# Housing Conditions and Sleep Health: Findings from the Personalized Environment and Genes Study

**DOI:** 10.64898/2026.12.15.26370468

**Authors:** Symielle A. Gaston, Dayna T. Neo, W. Braxton Jackson, Farida S. Akhtari, David C. Fargo, Janet E. Hall, Michael B. Fessler, Alison Motsinger-Reif, Chandra L. Jackson

**Author notes:** Equal contributions (Symielle A. Gaston, Dayna T. Neo). Please direct correspondence to Dr. Chandra L. Jackson at 111 TW Alexander Drive, MD A3-05, Research Triangle Park, N.C. 27709.

## Abstract

**Introduction:** Adverse housing conditions and poor sleep disproportionately affect certain sociodemographic groups, yet the housing-sleep relationship remains understudied across heterogeneous populations.

**Methods:** Using Personalized Environment and Genes Study data, we investigated associations between adverse housing conditions and multiple sleep dimensions as well as effect measure modification (EMM) by age, sex, race-ethnicity, educational attainment, type of current residence, and urbanicity/rurality. Participants reported five adverse housing conditions (yes vs. no) including no central heating system; no cooling/air conditioning; moisture, mildew, or mold; non-moisture-related renovations; and pests. Self-reported sleep dimensions included short sleep duration (<7 hours), long sleep onset latency (≥20 minutes), sleep maintenance difficulty, daytime dysfunction, and diagnoses of insomnia and sleep apnea. We used Poisson regression with robust variance to estimate prevalence ratios (PRs) and 95% confidence intervals (CIs) and examined modification using interaction terms and relative excess risk due to interaction.

**Results:** Among 3,070 adults (mean±SD age=53±15 years), most were women (69%), non-Hispanic White (81%), resided in detached houses (75%), and some in suburban areas (35%). Moisture, mildew, or mold and pests were most common (both 44%), which, along with ‘high’ (n≥2) adverse housing conditions, were associated with a higher prevalence of poorer sleep (e.g., pests–short sleep: PR=1.11 [95% CI:1.01-1.22]); pests–sleep apnea: PR=1.21 [1.00-1.47]). There was little evidence of EMM, except for some stronger associations among women and lower than expected additive associations among individuals with low educational attainment.

**Conclusion:** Adverse housing conditions were associated with poorer sleep health, with variation by sex and educational attainment.

## 1. INTRODUCTION

Restorative sleep is essential to human health and well-being [1]. However, in the United States (US), approximately 30% of adults report short sleep duration (<7 hours) [2], and 50 to 70 million Americans experience chronic sleep disorders [3]. Despite its public health burden, poor sleep is an under-recognized problem that is associated with a myriad of adverse health outcomes, including mental health disorders, acute and chronic diseases, and mortality [4–6]. Furthermore, studies have consistently shown that poor sleep health disproportionately affects populations that experience disparities in sleep-related health outcomes. For instance, age-related changes to sleep architecture, such as shorter sleep duration and increased fragmentation begin around age 50 years [7], and midlife to early late-life represents a sensitive period to sleep-related changes to cognitive performance [8]. Women are more likely than men to report poor sleep quality, and men are more likely than women to be diagnosed with sleep apnea [9]. These sleep disparities are associated with sex disparities in adverse mental health and cardiovascular health outcomes [9, 10]. Further, racial and ethnic groups, such as Black adults, compared to non-Hispanic White adults are more likely to report and objectively experience poorer sleep health as well as related chronic health conditions such as hypertension [11, 12]. Educational attainment is a robust direct determinant of health and a relatively stable, indirect marker of socioeconomic status (SES) in adulthood. For example, low versus high educational attainment is associated with both poor sleep health and higher burdens of chronic conditions through hypothesized pathways, such as conferring fewer protective resources against health impacts of adverse exposures [13–15]. Additionally, types of dwellings, which are influenced by SES, have been associated with sleep disparities and health outcomes [16–19]. For instance, a US study found individuals living in mobile homes were more likely to report poorer sleep than individuals living in houses or apartments [16]. Moreover, housing types are linked to mental and physical well-being through pathways that can also influence sleep, such as through exposures to physical (e.g., noise, temperature, chemical contaminants) and social (e.g., crowding, social isolation) conditions that vary across housing types [17, 20]. Additionally, residence in rural areas is linked to myriad health disparities that are hypothesized as partially explained by poor sleep health dimensions [21, 22].

The indoor housing environment represents an important factor influencing sleep health given that for most individuals, the majority of time is spent indoors, particularly time spent sleeping. For instance, US adults are estimated to spend 64% of their time indoors at home [23], which has implications for health. Notably, the World Health Organization highlights the importance of “healthy housing” or “shelter that supports a state of complete physical, mental, and social well-being” [24]. Indeed, both biological plausibility and epidemiologic evidence support the significance of “healthy housing” for sleep health. Adverse housing conditions, such as inadequate indoor temperature control, moisture/mold, and pests are hypothesized to negatively influence sleep through myriad potential pathways, such as by contributing to psychological distress, causing or exacerbating respiratory symptoms, reducing physical comfort, and heightening situational awareness [25–30]. Also, prior epidemiologic studies mostly suggest links between these adverse housing conditions as well as home renovations with multiple poor sleep dimensions like self-reported sleep problems, self-reported short sleep duration, insomnia symptoms, excessive daytime sleepiness, and sleep disorders [20, 26, 29, 31–39].

Despite this growing body of literature, most studies focused on temperature while not considering contributing modifiable factors such as home heating and cooling or mold/moisture in the home; few assessed renovations; and there was often limited generalizability due to many samples outside of the US and US samples of non-general populations such as current smokers or the elderly [17, 26, 27, 29, 31–33, 35–38, 40–45]. Additional investigations across sociodemographic populations in the US are important. Further, no studies in the US to date, to our knowledge, have investigated how relationships between adverse housing conditions and sleep may vary by multiple sociodemographic characteristics, including sex, race, ethnicity, and residence type despite prior evidence of higher burdens and potentially exacerbated relationships among, for instance, women and groups with disproportionately high socioeconomic burdens [17, 20, 28, 34, 46]. To address these gaps in the literature, the objectives of this study were to investigate associations between adverse housing conditions and multiple sleep health dimensions and to investigate whether these associations vary by age, sex, race and ethnicity, educational attainment, type of current residence, and urbanicity/rurality among a diverse cohort in North Carolina. We hypothesized that individuals exposed to adverse versus favorable housing conditions have a higher prevalence of poor sleep health dimensions. We further hypothesized that associations are stronger among older adults compared to younger adults, women compared to men, Hispanic and non-Hispanic Black compared to White individuals, individuals with lower versus higher educational attainment, individuals residing in mobile homes/trailers compared to other housing types (e.g., detached homes, apartments), and individuals residing in rural compared to non-rural areas.

## 2. METHODS

### 2.1 Data source and study population

We analyzed de-identified data from the Personalized Environment and Genes Study (PEGS) (data freeze version 3.1), a cohort of over 19,000 participants primarily residing in North Carolina with ongoing recruitment. The National Institutes of Health Institutional Review board approved the study protocol (NIH IRB #04E0053), and participants provided written informed consent. Enrollment in this National Institute of Environmental Health Sciences (NIEHS)-sponsored study began in 2002. Details about PEGS have been described previously [47, 48]. In brief, the study is designed to investigate disease etiology and identify modifiable risk factors for poor health outcomes by collecting genetic and environmental data. Participants were asked to complete three surveys to collect exposome data: (1) the Health and Exposure survey, which includes self-reported data on general health, lifestyle factors, family medical history, and occupational exposures; (2) the Internal Exposome Survey, which collects information on medication use and additional lifestyle factors including diet, physical activity, and sleep health; and (3) the External Exposome Survey, which collects information on residential and occupational environmental exposures. Questionnaires are available at: https://www.niehs.nih.gov/research/atniehs/labs/crb/studies/pegs/about/data.

In this analysis, ineligible participants included those who did not complete the Internal and External Exposome Surveys (n = 16,645) and any participant who was <18 years of age at enrollment (n = 1) (Supplemental Figure 1). The final analytic sample included 3,070 participants. Compared to included participants, excluded participants were more likely to be men, identify as Hispanic or Latino, Non-Hispanic Black, or as another race or ethnicity, and have missing data for measures of SES (e.g., educational attainment) as well as health behaviors and clinical characteristics (Supplemental Table 1).

### 2.2 Exposure assessment: Adverse housing conditions

We first assessed five individual housing conditions using the External Exposome Survey, including *no (central) heating; no cooling system; moisture, mildew, or mold* in the prior year*; pests;* and *renovations/repairs for anything other than moisture* in the prior year. Participants responded ‘yes’ or ‘no’ to questions about the five individual housing conditions, as detailed in Table 1. Lastly, we assessed *adverse housing conditions* as the sum of the ‘yes’ responses to the five individual conditions and categorized *adverse housing conditions* as ‘high’ (≥2 [the median value]) vs. ‘low’ (<2).

**Table 1.** Sociodemographic characteristics, clinical characteristics, health behaviors, residential characteristics, and sleep health dimensions of PEGS participants (n = 3,070) overall and by housing conditions.

| **Characteristic** | **Total Population** | **Heating<sup>1,2</sup>** |  | **Cooling<sup>3</sup>** |  | **Moisture, mildew, or mold<sup>4,5</sup>** |  | **Renovations/repairs for anything other than moisture<sup>6</sup>** |  | **Pests<sup>7,8</sup>** |  | **Adverse housing conditions<sup>9</sup>** |  |
|  |  | **No** | **Yes** | **No** | **Yes** | **Yes** | **No** | **Yes** | **No** | **Yes** | **No** | **High** | **Low** |
|---|---|---|---|---|---|---|---|---|---|---|---|---|---|
| Total | 3,070 (100.0) | 210 (6.9) | 2,851 (93.1) | 124 (4.0) | 2,946 (96.0) | 1,345 (43.8) | 1,723 (56.2) | 903 (29.4) | 2,167 (70.6) | 1,280 (43.6) | 1,658 (56.4) | 1,184 (38.6) | 1,886 (61.4) |
| ***Sociodemographic characteristics*** |  |  |  |  |  |  |  |  |  |  |  |  |  |
| Age (years) | 53.4 ± 14.6 | 48.4 ± 15.3 | 53.7 ± 14.5 | 49.0 ± 15.9 | 53.5 ± 14.5 | 54.2 ± 14.1 | 52.7 ± 14.9 | 50.1 ± 14.1 | 54.7 ± 14.6 | 53.7 ± 14.3 | 53.9 ± 14.4 | 52.5 ± 14.4 | 53.9 ± 14.7 |
| Sex |  |  |  |  |  |  |  |  |  |  |  |  |  |
| Men | 954 (31.1) | 67 (31.9) | 883 (31.0) | 50 (40.3) | 904 (30.7) | 395 (29.4) | 558 (32.4) | 280 (31.0) | 674 (31.1) | 388 (30.3) | 533 (32.1) | 363 (30.7) | 591 (31.3) |
| Women | 2,106 (68.6) | 141 (67.1) | 1,960 (68.7) | 74 (59.7) | 2,032 (69.0) | 944 (70.2) | 1,161 (67.4) | 621 (68.8) | 1,485 (68.5) | 890 (69.5) | 1,117 (67.4) | 819 (69.2) | 1,287 (68.2) |
| Missing | 10 (0.3) | 2 (1.0) | 8 (0.3) | 0 (0.0) | 10 (0.3) | 6 (0.4) | 4 (0.2) | 2 (0.2) | 8 (0.4) | 2 (0.2) | 8 (0.5) | 2 (0.2) | 8 (0.4) |
| Race and ethnicity |  |  |  |  |  |  |  |  |  |  |  |  |  |
| Hispanic or Latino | 93 (3.0) | 8 (3.8) | 84 (2.9) | 4 (3.2) | 89 (3.0) | 28 (2.1) | 65 (3.8) | 30 (3.3) | 63 (2.9) | 43 (3.4) | 43 (2.6) | 31 (2.6) | 62 (3.3) |
| Non-Hispanic Black | 297 (9.7) | 15 (7.1) | 280 (9.8) | 6 (4.8) | 291 (9.9) | 120 (8.9) | 177 (10.3) | 65 (7.2) | 232 (10.7) | 132 (10.3) | 143 (8.6) | 105 (8.9) | 192 (10.2) |
| Non-Hispanic White | 2,499 (81.4) | 171 (81.4) | 2,322 (81.4) | 105 (84.7) | 2,394 (81.3) | 1,116 (83.0) | 1,381 (80.2) | 750 (83.1) | 1,749 (80.7) | 1,036 (80.9) | 1,374 (82.9) | 975 (82.3) | 1,524 (80.8) |
| Another race and ethnicity | 173 (5.6) | 16 (7.6) | 157 (5.5) | 9 (7.3) | 164 (5.6) | 76 (5.7) | 97 (5.6) | 56 (6.2) | 117 (5.4) | 66 (5.2) | 93 (5.6) | 71 (6.0) | 102 (5.4) |
| Missing | 8 (0.3) | 0 (0.0) | 8 (0.3) | 0 (0.0) | 8 (0.3) | 5 (0.4) | 3 (0.2) | 2 (0.2) | 6 (0.3) | 3 (0.2) | 5 (0.3) | 2 (0.2) | 6 (0.3) |
| Educational attainment |  |  |  |  |  |  |  |  |  |  |  |  |  |
| ≤ High School/GED | 162 (5.3) | 10 (4.8) | 151 (5.3) | 5 (4.0) | 157 (5.3) | 44 (3.3) | 117 (6.8) | 33 (3.7) | 129 (6.0) | 59 (4.6) | 95 (5.7) | 39 (3.3) | 123 (6.5) |
| Some college/technical or vocational degree | 601 (19.6) | 45 (21.4) | 552 (19.4) | 15 (12.1) | 586 (19.9) | 246 (18.3) | 354 (20.5) | 167 (18.5) | 434 (20.0) | 255 (19.9) | 327 (19.7) | 220 (18.6) | 381 (20.2) |
| Bachelor's degree or higher | 2,023 (65.9) | 135 (64.3) | 1,885 (66.1) | 93 (75.0) | 1,930 (65.5) | 916 (68.1) | 1,107 (64.2) | 605 (67.0) | 1,418 (65.4) | 832 (65.0) | 1,098 (66.2) | 793 (67.0) | 1,230 (65.2) |
| Missing | 284 (9.3) | 20 (9.5) | 263 (9.2) | 11 (8.9) | 273 (9.3) | 139 (10.3) | 145 (8.4) | 98 (10.9) | 186 (8.6) | 134 (10.5) | 138 (8.3) | 132 (11.1) | 152 (8.1) |
| Annual household income |  |  |  |  |  |  |  |  |  |  |  |  |  |
| <\$20,000 - \$49,999 | 781 (25.4) | 88 (41.9) | 691 (24.2) | 50 (40.3) | 731 (24.8) | 348 (25.9) | 432 (25.1) | 197 (21.8) | 584 (26.9) | 266 (20.8) | 458 (27.6) | 280 (23.6) | 501 (26.6) |
| \$50,0000 - \$79,999 | 761 (24.8) | 38 (18.1) | 721 (25.3) | 21 (16.9) | 740 (25.1) | 317 (23.6) | 444 (25.8) | 237 (26.2) | 524 (24.2) | 308 (24.1) | 419 (25.3) | 272 (23.0) | 489 (25.9) |
| ≥ \$80,000 | 1,197 (39.0) | 63 (30.0) | 1,131 (39.7) | 39 (31.5) | 1,158 (39.3) | 525 (39.0) | 672 (39.0) | 364 (40.3) | 833 (38.4) | 555 (43.4) | 616 (37.2) | 489 (41.3) | 708 (37.5) |
| Missing | 331 (10.8) | 21 (10.0) | 308 (10.8) | 14 (11.3) | 317 (10.8) | 155 (11.5) | 175 (10.2) | 105 (11.6) | 226 (10.4) | 151 (11.8) | 165 (10.0) | 143 (12.1) | 188 (10.0) |
| ***Residential characteristics*** |  |  |  |  |  |  |  |  |  |  |  |  |  |
| Type of current residence |  |  |  |  |  |  |  |  |  |  |  |  |  |
| Detached house | 2,311 (75.3) | 124 (59.0) | 2,183 (76.6) | 74 (59.7) | 2,237 (75.9) | 1,027 (76.4) | 1,284 (74.5) | 717 (79.4) | 1,594 (73.6) | 1,009 (78.8) | 1,252 (75.5) | 920 (77.7) | 1,391 (73.8) |
| Duplex/triplex or Row house/town house | 290 (9.4) | 24 (11.4) | 265 (9.3) | 15 (12.1) | 275 (9.3) | 114 (8.5) | 176 (10.2) | 70 (7.8) | 220 (10.2) | 106 (8.3) | 167 (10.1) | 88 (7.4) | 202 (10.7) |
| Apartment | 298 (9.7) | 49 (23.3) | 248 (8.7) | 24 (19.4) | 274 (9.3) | 128 (9.5) | 169 (9.8) | 78 (8.6) | 220 (10.2) | 104 (8.1) | 139 (8.4) | 118 (10.0) | 180 (9.5) |
| Mobile home / trailer | 83 (2.7) | 4 (1.9) | 79 (2.8) | 2 (1.6) | 81 (2.7) | 41 (3.0) | 42 (2.4) | 11 (1.2) | 72 (3.3) | 30 (2.3) | 52 (3.1) | 23 (1.9) | 60 (3.2) |
| Other type of housing | 80 (2.6) | 8 (3.8) | 72 (2.5) | 7 (5.6) | 73 (2.5) | 34 (2.5) | 46 (2.7) | 24 (2.7) | 56 (2.6) | 30 (2.3) | 42 (2.5) | 33 (2.8) | 47 (2.5) |
| Missing | 8 (0.3) | 1 (0.5) | 4 (0.1) | 2 (1.6) | 6 (0.2) | 1 (0.1) | 6 (0.3) | 3 (0.3) | 5 (0.2) | 1 (0.1) | 6 (0.4) | 2 (0.2) | 6 (0.3) |
| Urbanicity/rurality of current residence |  |  |  |  |  |  |  |  |  |  |  |  |  |
| Urban | 698 (22.7) | 82 (39.0) | 616 (21.6) | 40 (32.3) | 658 (22.3) | 315 (23.4) | 383 (22.2) | 200 (22.1) | 498 (23.0) | 307 (24.0) | 347 (20.9) | 289 (24.4) | 409 (21.7) |
| Suburban | 1,077 (35.1) | 28 (13.3) | 1,046 (36.7) | 22 (17.7) | 1,055 (35.8) | 462 (34.3) | 615 (35.7) | 315 (34.9) | 762 (35.2) | 457 (35.7) | 570 (34.4) | 387 (32.7) | 690 (36.6) |
| Small town | 664 (21.6) | 44 (21.0) | 618 (21.7) | 30 (24.2) | 634 (21.5) | 294 (21.9) | 370 (21.5) | 201 (22.3) | 463 (21.4) | 293 (22.9) | 351 (21.2) | 270 (22.8) | 394 (20.9) |
| Rural | 563 (18.3) | 51 (24.3) | 512 (18.0) | 27 (21.8) | 536 (18.2) | 248 (18.4) | 315 (18.3) | 175 (19.4) | 388 (17.9) | 198 (15.5) | 355 (21.4) | 219 (18.5) | 344 (18.2) |
| Other residence location | 35 (1.1) | 3 (1.4) | 32 (1.1) | 3 (2.4) | 32 (1.1) | 15 (1.1) | 20 (1.2) | 6 (0.7) | 29 (1.3) | 15 (1.2) | 19 (1.1) | 11 (0.9) | 24 (1.3) |
| Missing | 33 (1.1) | 2 (1.0) | 27 (0.9) | 2 (1.6) | 31 (1.1) | 11 (0.8) | 20 (1.2) | 6 (0.7) | 27 (1.2) | 10 (0.8) | 16 (1.0) | 8 (0.7) | 25 (1.3) |
| Duration of residency (months) | 150.6 ± 139.1 | 129.9 ± 161.9 | 152.1 ± 137.3 | 113.9 ± 148.0 | 152.1 ± 138.6 | 173.2 ± 141.6 | 132.8 ± 134.5 | 126.9 ± 128.4 | 160.5 ± 42.2 | 159.6 ± 137.7 | 151.4 ± 140.3 | 160.3 ± 143.2 | 144.4 ± 136.1 |
| ***Health behaviors and clinical characteristics*** |  |  |  |  |  |  |  |  |  |  |  |  |  |
| Current smoking |  |  |  |  |  |  |  |  |  |  |  |  |  |
| Yes | 198 (6.4) | 18 (8.6) | 178 (6.2) | 8 (6.5) | 190 (6.4) | 77 (5.7) | 120 (7.0) | 59 (6.5) | 139 (6.4) | 66 (5.2) | 118 (7.1) | 66 (5.6) | 132 (7.0) |
| No | 2,584 (84.2) | 171 (81.4) | 2,406 (84.4) | 104 (83.9) | 2,480 (84.2) | 1,130 (84.0) | 1,453 (84.3) | 743 (82.3) | 1,841 (85.0) | 1,078 (84.2) | 1,399 (84.4) | 982 (82.9) | 1,602 (84.9) |
| Missing | 288 (9.4) | 21 (10.0) | 267 (9.4) | 12 (9.7) | 276 (9.4) | 138 (10.3) | 150 (8.7) | 101 (11.2) | 187 (8.6) | 136 (10.6) | 141 (8.5) | 136 (11.5) | 152 (8.1) |
| Current alcohol use |  |  |  |  |  |  |  |  |  |  |  |  |  |
| Yes | 1,898 (61.8) | 131 (62.4) | 1,762 (61.8) | 83 (66.9) | 1,815 (61.6) | 801 (59.6) | 1,095 (63.6) | 565 (62.6) | 1,333 (61.5) | 781 (61.0) | 1,030 (62.1) | 705 (59.5) | 1,193 (63.3) |
| No | 724 (23.6) | 48 (22.9) | 672 (23.6) | 25 (20.2) | 699 (23.7) | 336 (25.0) | 388 (22.5) | 191 (21.2) | 533 (24.6) | 300 (23.4) | 401 (24.2) | 285 (24.1) | 439 (23.3) |
| Missing | 448 (14.6) | 31 (14.8) | 417 (14.6) | 16 (12.9) | 432 (14.7) | 208 (15.5) | 240 (13.9) | 147 (16.3) | 301 (13.9) | 199 (15.5) | 227 (13.7) | 194 (16.4) | 254 (13.5) |
| Body Mass Index (BMI, kg/m<sup>2</sup>) |  |  |  |  |  |  |  |  |  |  |  |  |  |
| Underweight (<18.5 kg/m<sup>2</sup>) | 43 (1.4) | 5 (2.4) | 38 (1.3) | 2 (1.6) | 41 (1.4) | 19 (1.4) | 24 (1.4) | 13 (1.4) | 30 (1.4) | 14 (1.1) | 28 (1.7) | 17 (1.4) | 26 (1.4) |
| Recommended weight (18.5 - < 25 kg/m<sup>2</sup>) | 1,035 (33.7) | 72 (34.3) | 963 (33.8) | 55 (44.4) | 980 (33.3) | 453 (33.7) | 582 (33.8) | 325 (36.0) | 710 (32.8) | 399 (31.2) | 587 (35.4) | 392 (33.1) | 643 (34.1) |
| Overweight (25 - < 30 kg/m<sup>2</sup>) | 860 (28.0) | 57 (27.1) | 799 (28.0) | 31 (25.0) | 829 (28.1) | 355 (26.4) | 504 (29.3) | 263 (29.1) | 597 (27.5) | 360 (28.1) | 464 (28.0) | 325 (27.4) | 535 (28.4) |
| Obesity (≥ 30 kg/m<sup>2</sup>) | 834 (27.2) | 52 (24.8) | 777 (27.3) | 21 (16.9) | 813 (27.6) | 370 (27.5) | 463 (26.9) | 203 (22.5) | 631 (29.1) | 368 (28.8) | 432 (26.1) | 309 (26.1) | 525 (27.8) |
| Missing | 298 (9.7) | 24 (11.4) | 274 (9.6) | 15 (12.1) | 283 (9.6) | 148 (11.0) | 150 (8.7) | 99 (11.0) | 199 (9.2) | 139 (10.9) | 147 (8.9) | 141 (11.9) | 157 (8.3) |
| Sleep medication use |  |  |  |  |  |  |  |  |  |  |  |  |  |
| Yes | 365 (11.9) | 14 (6.7) | 350 (12.3) | 8 (6.5) | 357 (12.1) | 167 (12.4) | 198 (11.5) | 121 (13.4) | 244 (11.3) | 183 (14.3) | 174 (10.5) | 151 (12.8) | 214 (11.3) |
| No | 2,661 (86.7) | 192 (91.4) | 2,464 (86.4) | 111 (89.5) | 2,550 (86.6) | 1,161 (86.3) | 1,500 (87.1) | 774 (85.7) | 1,887 (87.1) | 1,083 (84.6) | 1,455 (87.8) | 1,018 (86.0) | 1,643 (87.1) |
| Missing | 44 (1.4) | 4 (1.9) | 37 (1.3) | 5 (4.0) | 39 (1.3) | 17 (1.3) | 25 (1.5) | 8 (0.9) | 36 (1.7) | 14 (1.1) | 29 (1.7) | 15 (1.3) | 29 (1.5) |
| Physical activity<sup>10</sup> |  |  |  |  |  |  |  |  |  |  |  |  |  |
| Met physical activity guidelines | 481 (15.7) | 38 (18.1) | 442 (15.5) | 33 (26.6) | 448 (15.2) | 190 (14.1) | 291 (16.9) | 149 (16.5) | 332 (15.3) | 182 (14.2) | 271 (16.3) | 174 (14.7) | 307 (16.3) |
| Some physical activity | 2,351 (76.6) | 154 (73.3) | 2,192 (76.9) | 84 (67.7) | 2,267 (77.0) | 1,060 (78.8) | 1,291 (74.9) | 698 (77.3) | 1,653 (76.3) | 1,007 (78.7) | 1,253 (75.6) | 932 (78.7) | 1,419 (75.2) |
| No physical activity | 216 (7.0) | 13 (6.2) | 203 (7.1) | 5 (4.0) | 211 (7.2) | 83 (6.2) | 133 (7.7) | 48 (5.3) | 168 (7.8) | 84 (6.6) | 120 (7.2) | 68 (5.7) | 148 (7.8) |
| Missing | 22 (0.7) | 5 (2.4) | 14 (0.5) | 2 (1.6) | 20 (0.7) | 12 (0.9) | 8 (0.5) | 8 (0.9) | 14 (0.6) | 7 (0.5) | 14 (0.8) | 10 (0.8) | 12 (0.6) |
| ***Sleep health dimensions*** |  |  |  |  |  |  |  |  |  |  |  |  |  |
| Sleep duration |  |  |  |  |  |  |  |  |  |  |  |  |  |
| Short (< 7 hrs) | 1,113 (36.3) | 72 (34.3) | 1,037 (36.4) | 39 (31.5) | 1,074 (36.5) | 495 (36.8) | 617 (35.8) | 326 (36.1) | 787 (36.3) | 496 (38.8) | 570 (34.4) | 449 (37.9) | 664 (35.2) |
| Recommended (≥ 7 hrs) | 1,937 (63.1) | 138 (65.7) | 1,796 (63.0) | 83 (66.9) | 1,854 (62.9) | 842 (62.6) | 1,095 (63.6) | 573 (63.5) | 1,364 (62.9) | 779 (60.9) | 1,074 (64.8) | 730 (61.7) | 1,207 (64.0) |
| Missing | 20 (0.7) | 0 (0.0) | 18 (0.6) | 2 (1.6) | 18 (0.6) | 8 (0.6) | 11 (0.6) | 4 (0.4) | 16 (0.7) | 5 (0.4) | 14 (0.8) | 5 (0.4) | 15 (0.8) |
| Long sleep onset latency |  |  |  |  |  |  |  |  |  |  |  |  |  |
| Yes | 887 (28.9) | 65 (31.0) | 818 (28.7) | 29 (23.4) | 858 (29.1) | 400 (29.7) | 486 (28.2) | 271 (30.0) | 616 (28.4) | 382 (29.8) | 455 (27.4) | 362 (30.6) | 525 (27.8) |
| No | 2,164 (70.5) | 145 (69.0) | 2,016 (70.7) | 93 (75.0) | 2,071 (70.3) | 937 (69.7) | 1,227 (71.2) | 629 (69.7) | 1,535 (70.8) | 893 (69.8) | 1,189 (71.7) | 817 (69.0) | 1,347 (71.4) |
| Missing | 19 (0.6) | 0 (0.0) | 17 (0.6) | 2 (1.6) | 17 (0.6) | 8 (0.6) | 10 (0.6) | 3 (0.3) | 16 (0.7) | 5 (0.4) | 14 (0.8) | 5 (0.4) | 14 (0.7) |
| Sleep maintenance difficulty |  |  |  |  |  |  |  |  |  |  |  |  |  |
| Yes | 995 (32.4) | 59 (28.1) | 933 (32.7) | 37 (29.8) | 958 (32.5) | 468 (34.8) | 526 (30.5) | 305 (33.8) | 690 (31.8) | 404 (31.6) | 551 (33.2) | 394 (33.3) | 601 (31.9) |
| No | 2,030 (66.1) | 149 (71.0) | 1,877 (65.8) | 81 (65.3) | 1,949 (66.2) | 857 (63.7) | 1,173 (68.1) | 593 (65.7) | 1,437 (66.3) | 862 (67.3) | 1,078 (65.0) | 776 (65.5) | 1,254 (66.5) |
| Missing | 45 (1.5) | 2 (1.0) | 41 (1.4) | 6 (4.8) | 39 (1.3) | 20 (1.5) | 24 (1.4) | 5 (0.6) | 40 (1.8) | 14 (1.1) | 29 (1.7) | 14 (1.2) | 31 (1.6) |
| Daytime dysfunction |  |  |  |  |  |  |  |  |  |  |  |  |  |
| Yes | 50 (1.6) | 1 (0.5) | 49 (1.7) | 2 (1.6) | 48 (1.6) | 29 (2.2) | 21 (1.2) | 19 (2.1) | 31 (1.4) | 20 (1.6) | 28 (1.7) | 23 (1.9) | 27 (1.4) |
| No | 2,972 (96.8) | 205 (97.6) | 2,761 (96.8) | 118 (95.2) | 2,854 (96.9) | 1,292 (96.1) | 1,679 (97.4) | 875 (96.9) | 2,097 (96.8) | 1,245 (97.3) | 1,598 (96.4) | 1,147 (96.9) | 1,825 (96.8) |
| Missing | 48 (1.6) | 4 (1.9) | 41 (1.4) | 4 (3.2) | 44 (1.5) | 24 (1.8) | 23 (1.3) | 9 (1.0) | 39 (1.8) | 15 (1.2) | 32 (1.9) | 14 (1.2) | 34 (1.8) |
| Diagnosed insomnia |  |  |  |  |  |  |  |  |  |  |  |  |  |
| Yes | 87 (2.8) | 5 (2.4) | 81 (2.8) | 0 (0.0) | 87 (3.0) | 42 (3.1) | 45 (2.6) | 24 (2.7) | 63 (2.9) | 41 (3.2) | 43 (2.6) | 35 (3.0) | 52 (2.8) |
| No | 2,960 (96.4) | 205 (97.6) | 2,749 (96.4) | 121 (97.6) | 2,839 (96.4) | 1,293 (96.1) | 1,666 (96.7) | 876 (97.0) | 2,084 (96.2) | 1,231 (96.2) | 1,600 (96.5) | 1,142 (96.5) | 1,818 (96.4) |
| Missing | 23 (0.7) | 0 (0.0) | 21 (0.7) | 3 (2.4) | 20 (0.7) | 10 (0.7) | 12 (0.7) | 3 (0.3) | 20 (0.9) | 8 (0.6) | 15 (0.9) | 7 (0.6) | 16 (0.8) |
| Diagnosed sleep apnea |  |  |  |  |  |  |  |  |  |  |  |  |  |
| Yes | 362 (11.8) | 24 (11.4) | 338 (11.9) | 10 (8.1) | 352 (11.9) | 158 (11.7) | 204 (11.8) | 84 (9.3) | 278 (12.8) | 172 (13.4) | 181 (10.9) | 127 (10.7) | 235 (12.5) |
| No | 2,685 (87.5) | 186 (88.6) | 2,492 (87.4) | 111 (89.5) | 2,574 (87.4) | 1,177 (87.5) | 1,507 (87.5) | 816 (90.4) | 1,869 (86.2) | 1,100 (85.9) | 1,462 (88.2) | 1,050 (88.7) | 1,635 (86.7) |
| Missing | 23 (0.7) | 0 (0.0) | 21 (0.7) | 3 (2.4) | 20 (0.7) | 10 (0.7) | 12 (0.7) | 3 (0.3) | 20 (0.9) | 8 (0.6) | 15 (0.9) | 7 (0.6) | 16 (0.8) |
| Cumulative poor sleep score<sup>11</sup> |  |  |  |  |  |  |  |  |  |  |  |  |  |
| High | 381 (12.4) | 26 (12.4) | 352 (12.3) | 10 (8.1) | 371 (12.6) | 174 (12.9) | 206 (12.0) | 112 (12.4) | 269 (12.4) | 167 (13.0) | 201 (12.1) | 151 (12.8) | 230 (12.2) |
| Low | 2,672 (87.0) | 184 (87.6) | 2,484 (87.1) | 112 (90.3) | 2,560 (86.9) | 1,163 (86.5) | 1,509 (87.6) | 788 (87.3) | 1,884 (86.9) | 1,108 (86.6) | 1,445 (87.2) | 1,028 (86.8) | 1,644 (87.2) |
| Missing | 17 (0.6) | 0 (0.0) | 15 (0.5) | 2 (1.6) | 15 (0.5) | 8 (0.6) | 8 (0.5) | 3 (0.3) | 14 (0.6) | 5 (0.4) | 12 (0.7) | 5 (0.4) | 12 (0.6) |
| Latent classes of sleep health<sup>12,13</sup> |  |  |  |  |  |  |  |  |  |  |  |  |  |
| Favorable | 2,432 (79.7) | 168 (80.0) | 2,261 (79.7) | 104 (85.1) | 2,328 (79.4) | 1,052 (78.7) | 1,380 (80.5) | 708 (78.7) | 1,724 (80.1) | 1,005 (78.8) | 1,329 (80.7) | 926 (78.6) | 1,506 (80.4) |
| Poor | 621 (20.34) | 42 (20.0) | 575 (20.3) | 18 (14.9) | 603 (20.6) | 285 (21.3) | 335 (19.5) | 192 (21.3) | 429 (19.9) | 270 (21.2) | 317 (19.3) | 253 (21.4) | 368 (19.6) |

Data are presented as mean ± standard deviation or n (%).
<sup>1</sup>Missing 'heating': n = 9
<sup>2</sup>Absence of a central heating system was assessed by asking participants, 'Does your current residence have a central heating system with ducts that blow air into most rooms?'. Participants responded 'yes' or 'no'.
<sup>3</sup>Absence of a cooling system was assessed by asking participants, 'Do you use air conditioning to cool your current residence?'. Participants responded 'yes' or 'no'.
<sup>4</sup>Missing 'moisture, mildew, or mold': n = 2
<sup>5</sup>Moisture, mildew, or mold was assessed by asking participants four questions regarding dampness, mildew odor or musty smell, renovations/repairs due to moisture damage, and presence of mold: '(1) During the past 12 months, has there been water or dampness in your residence from broken pipes, leaks, heavy rain, or floods', dichotomized as 'yes' or 'no'; (2) 'How many weeks in the last 52 weeks (1 year) has your residence had a mildew odor or musty smell', dichotomized as 'yes' for ≥1 week and 'no' for 0 weeks; (3) 'During the time you have lived there, have there been renovations or repairs (due to moisture damage) in your residence?', dichotomized as 'yes' or 'no'; and (4) 'How many weeks in the last 52 weeks (1 year) have you noticed mold in our residence dichotomized as 'yes' for ≥ 1 week and 'no' for 0 weeks. The responses to the prior four questions to capture moisture, mildew, or mold were combined and dichotomized as ‘yes’ if participants responded ‘yes’ or ‘1 or more weeks’ to any of the questions versus ‘no’ if participants responded ‘no’ or ‘0 weeks’ to all the questions. Further, if participants left ≤3  responses blank but reported ‘no’ to at least one question about moisture, mildew, or mold (~4% of observations), response was categorized as ‘no’. If participants did not respond to any of the four questions, moisture, mildew, or mold was coded as missing.
<sup>6</sup>Renovations/repairs for anything other than moisture was assessed by asking participants, 'Other than for moisture damage, has there been painting, wall-papering, or floor refinishing in your current residence during the past 12 months?'. Participants responded 'yes' or 'no'.
<sup>7</sup>Missing 'pests': n = 132
<sup>8</sup>Pests was assessed by asking participants, 'During the time you have been living in your current residence, has your residence ever been treated regularly with insecticides or pesticides, either by you or someone else?'. Participants responded 'yes' or 'no'.
<sup>9</sup>Adverse housing conditions is a cumulative measure of all adverse physical housing conditions. This was defined as 'High' if participants reported ≥ 2 housing exposures and 'Low' if participants reported < 2 housing exposures.
<sup>10</sup>Individuals reported physical activity responding to three questions: (1) 'Times per week on average spent exercising more than 15 minutes - mild exercise', (2) 'Times per week on average spent exercising more than 15 minutes - moderate exercise', and (3) 'Times per week on average spent exercising more than 15 minutes - strenuous exercise'. Physical activity was defined as 'Met physical activity requirements' if participants reported any combination of having 75 minutes of strenuous exercise or 150 minutes of moderate exercise, 'Some physical activity' if participants reported any amount of exercise less than 75 minutes of strenuous exercise or 150 minutes of moderate exercise, and 'No physical activity' if participants reported 0 times per week for mild, moderate, and strenuous exercise.
<sup>11</sup>Cumulative poor sleep score was derived by allotting one point per sleep dimension. High poor sleep score was defined as having a score of ≥ 3 sleep health dimensions. Low poor sleep score was defined as having a score of < 3 sleep health dimensions.
<sup>12</sup>The sum counts may not match the total N because pooled estimates are based on averaged class proportions across imputations. Pooled results reflect averaged proportions rather than raw counts.
<sup>13</sup>Multiple imputation was applied only to the covariates in the latent class model. Since latent class indicators were not imputed, individuals missing all latent class indicators could not be assigned a posterior class probability and as such, were excluded from the latent class frequency counts.

### 2.3 Outcome assessment: Sleep health

In the Internal Exposome survey, participants reported sleep during the past month and whether they had ever been diagnosed with a sleep disorder. The questions and details on derivation are provided in Supplemental Table 2. Briefly, we captured (1) weekday-weekend weighted average sleep duration during the past month dichotomized as short (<7 hours) versus recommended (≥7 hours) based on joint recommendations by the Sleep Research Society and the American Academy of Sleep Medicine [49]; (2) long sleep onset latency (SOL) in the past month as ‘yes’ (≥ 20 minutes to fall asleep) versus ‘no’ (≤19 minutes to fall asleep); (3) sleep maintenance difficulty during the past month dichotomized as ‘yes’ (‘very often’ or ‘fairly often’) versus ‘no’ (‘sometimes’, ‘almost never’, or ‘never’); (4) daytime dysfunction in the past month dichotomized as ‘yes’ (≥3 times per week) versus ‘no’ (≤2 times per week); (5) diagnosis of insomnia (yes vs. no); and (6) diagnosis of sleep apnea (yes vs. no). We then derived a cumulative poor sleep score by assigning one point per each ‘yes’ response to the six aforementioned sleep dimensions and summing them. Higher scores indicated poorer sleep, and we dichotomized the scores as high (≥ 3) vs. low (< 3).

Lastly, we conducted a latent class analysis (LCA) of the six dichotomous sleep dimensions (further described in Supplemental Methods) to identify groups of participants with similar sleep patterns, adjusting for sociodemographic characteristics, sleep medication use, and residence characteristics. We identified that the model with two latent classes (“poor” and “favorable” sleep health) best fit the data (Supplemental Tables 3A-3B). The latent class analysis was performed in SAS 9.4 (SAS Institute, Cary, NC, USA) using *proc lca.[50]*

### 2.4 Potential confounders

Potential confounders that were self-reported in surveys were selected based on prior literature. These included age at completion of the Exposome A survey (years), sex (men, women), self-identified race and ethnicity (Hispanic or Latino, non-Hispanic Black, non-Hispanic White, and another race and ethnicity including American Indian and Alaska Native, Asian, Native Hawaiian or other Pacific Islanders, non-Hispanic multiple races, and missing or unknown race and ethnicity), educational attainment (≤12^th^ grade/high school graduate or equivalent (GED), some college/technical or vocational degree, ≥Bachelor’s degree), prescription or over the counter sleep medication use (yes [≥3 times/week], no [<3 times/week]), length of residence (months), type of current residence (detached house, duplex/triplex or row/townhouse, apartment, mobile home/trailer, and other), and urbanicity/rurality of current residence (urban, suburban, small town, rural, and other).

### 2.5 Potential effect measure modifiers

Age (< 55 vs. ≥ 55 years), sex, race and ethnicity, educational attainment, type of current residence, and urbanicity/rurality were also assessed as effect measure modifiers. Only categories with as little heterogeneity as possible were included for race and ethnicity (Hispanic or Latino, non-Hispanic Black, non-Hispanic White), type of current residence (all categories except ‘other’), and urbanicity/rurality (all categories except ‘other’) to allow for interpretability.

### 2.6 Statistical analysis

Frequencies and percentages for categorical variables and mean ± standard deviations for continuous variables are presented for the overall population as well as by median age, sex, race and ethnicity, educational attainment, type of current residence, urbanicity/rurality, and sleep medication use.

We used multiple imputation with fully conditional specification to account for missing data, including sex (0.33% missing), race and ethnicity (0.26% missing), educational attainment (9.3% missing), type of current residence (0.26% missing), urbanicity/rurality (1.1% missing), and sleep medication use (1.4%). Although less than 5% of eligible participants were missing data for sex, race and ethnicity, type of current residence, urbanicity/rurality, and sleep medication use, we imputed these variables to better account for missingness when constructing the latent class variables for sleep health. We conducted 20 imputation cycles and pooled results from all imputation datasets using the *proc mianalyze* procedure in SAS.

We conducted modified Poisson regression with robust variance estimation in each imputed dataset and pooled results to estimate prevalence ratios (PRs) and 95% confidence intervals (CIs) for associations between adverse housing conditions and each sleep health dimension, separately. For the total population, we estimated two models. The first model was adjusted for age, sex, race and ethnicity, educational attainment, and sleep medication use, and the second model was adjusted for Model 1 covariates plus duration of residency, type of current residence, and urbanicity/rurality.

In addition, we tested for multiplicative and additive effect measure modification (EMM) by age, sex, race and ethnicity, educational attainment, type of current residence, and urbanicity/rurality separately. We assessed multiplicative EMM by including cross-product terms for each exposure-modifier combination and subsequently examined the Wald chi-square p-value for significance. To assess additive EMM, we calculated the relative excess risk due to interaction (RERI) and 95% CIs based on standard errors obtained using the delta method [51]. As a sensitivity analysis, we also tested for multiplicative and additive EMM by sleep medication use since it may impact associations between adverse housing conditions and sleep. Specifically, chronic exposure to environmental stressors related to adverse housing conditions (e.g. pest infestations) may be associated with sleep medication use, as continued exposure may contribute to anxiety and sleep disruptions that may prompt individuals to seek pharmacologic interventions [34]. Additionally, sleep medications directly influence sleep outcomes, independent of housing conditions, and may improve sleep despite chronic exposure to adverse housing conditions [52]. As such, this may subsequently attenuate or mask the observed associations between adverse housing conditions and sleep health.

Statistical significance was determined using a two-sided p-value of 0.05. All analyses were conducted using SAS 9.4 (SAS Institute, Cary, NC, USA). All data visualizations were created using Python version 3.11.12 within the Spyder Integrated Development Environment (IDE) version 6.0.7.

## 3. RESULTS

### 3.1 Study population characteristics

Among the 3,070 eligible participants, the mean age ± standard deviation at Exposome A completion was 53 ± 15 years (range: 18.6 – 98.3 years), and the majority were women (67%) and identified as non-Hispanic White (81%, followed by non-Hispanic Black (9.7%), another race and ethnicity (5.6%) and Hispanic/Latino (3.0%); Table 1). Further, most (66%) completed a Bachelor’s degree or higher, and 39% reported an annual household income of ≥$80,000. Approximately 75% of participants resided in a detached house and 35% resided in suburban areas while 40% resided in a small town or rural areas. Mean duration of residing in current residence was approximately 13 years (151 ± 139 months). Twelve percent of participants reported taking either prescription or over-the-counter sleep medication at least three times per week. Sleep disturbances were prevalent, including short sleep duration (36%), long SOL (29%), and sleep maintenance difficulty (32%). Daytime dysfunction (1.6%) and reports of diagnosed insomnia (2.8%) and sleep apnea (12%) were less frequent. Overall, 12% of participants had a high cumulative poor sleep score and 20% had latent class membership in the ‘poor’ sleep health category.

Pertaining to housing conditions, moisture, mildew, or mold and pests in the home were most frequently reported (both ∼44%), followed by renovations/repairs for things other than moisture (29%), no central heating (6.9%), and no cooling (4%). Approximately 39% of participants reported ‘high’ (≥2) adverse housing conditions. Participants with ‘high’ versus ‘low’ adverse housing conditions were slightly younger with little variation (<1-2% difference) by other sociodemographic characteristics, sleep medication use, and sleep dimensions. However, there was larger variation in residence characteristics. For example, participants with ‘high’ versus ‘low’ adverse housing conditions were more likely to reside in a detached house (78% vs. 74%) for a longer period of time (160±143 months vs. 144±136 months). Descriptive statistics for sociodemographic, residential, health behavior, clinical, and sleep health characteristics stratified by individual housing conditions along with age, sex, race and ethnicity, educational attainment, type of current residence, urbanicity/rurality, and sleep medication use separately are shown in Supplemental Tables 4-10.

### 3.2 Fully-adjusted associations between adverse housing conditions and sleep health

#### 3.2.1 Overall associations

##### 3.2.1.1 Individual adverse housing conditions

###### Overall

The absence of a central heating system and the absence of a cooling system were not associated with any of the sleep health dimensions (Figures 1–6). Moisture, mildew, or mold in the residence was associated with a 13% higher adjusted prevalence of sleep maintenance difficulty (PR=1.13 [95% CI:1.02,1.25]), and imprecisely, with anywhere between a 6% lower to three times higher prevalence of daytime dysfunction (PR=1.70 [95% CI:0.94, 3.06]) after adjustment; there were no associations with remaining sleep dimensions. Renovations/repairs (for other than moisture) were possibly associated with sleep maintenance difficulty (PR=1.07 [95% CI:0.96,1.20]) and a marginal association with lower prevalence of diagnosed sleep apnea (PR=0.80 [95% CI:0.64,1.00]), with no associations with remaining sleep dimensions. Compared with participants who did not report pests, participants who reported pests had an 11% higher prevalence of short sleep duration (PR=1.11 [95% CI:1.01, 1.22]) and a 21% higher prevalence of diagnosed sleep apnea (PR=1.21 [95% CI:1.00,1.47]), with no associations for remaining sleep dimensions.

**Figure 1.**
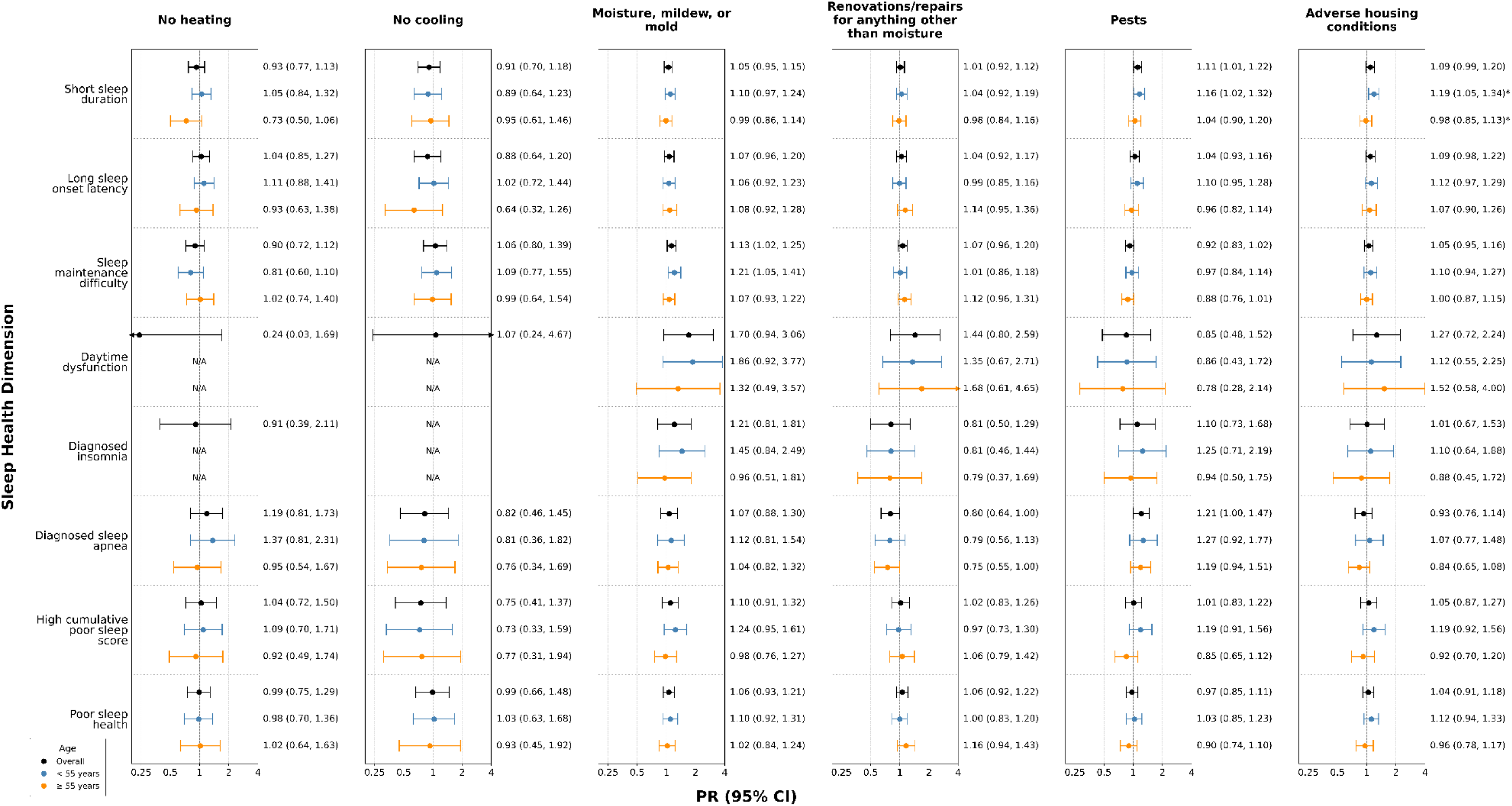
Prevalence ratios and 95% confidence intervals for associations between adverse housing conditions and sleep health dimensions among PEGS participants (n = 3,070), overall and by age. Models are adjusted for sex (men, women), race and ethnicity (Hispanic or Latino, Non-Hispanic Black, Non-Hispanic White, another race and ethnicity), educational attainment (≤ 12^th^ grade/high school graduate/GED, some college/technical or vocational degree, ≥ Bachelor’s degree), type of current residence (detached house, duplex/triplex or row/town house, apartment, mobile home/trailer, other), urbanicity/rurality of current residence (urban, suburban, small town, rural, other), duration of residency (months), and sleep medication use (yes, no). *Wald p-value for the interaction between adverse housing conditions and age for short sleep duration = 0.04.

##### 3.2.1.2 ‘High’ adverse housing conditions

Point estimates across several sleep dimensions were consistently elevated after adjustment, although lower and upper bounds of corresponding confidence intervals ranged from close to the null to moderately higher PRs. For instance, fully-adjusted PRs for ‘high’ vs. ‘low’ adverse housing conditions were 1.09 [95% CI:0.99,1.20], 1.09 [95% CI:0.98,1.22], and 1.05 [95% CI:0.95,1.16] for short sleep duration, long SOL, and sleep maintenance difficulty, respectively (Figures 1–6).

#### 3.2.2 Effect measure modification (EMM): Null or inconsistent findings by age, sex, race and ethnicity, type of housing, and urbanicity/rurality

##### 3.2.2.1 Individual adverse housing conditions

Certain stratum could not be estimated, such as those for exposures and effect modifiers with low prevalence (e.g., no heating, no cooling, daytime dysfunction, diagnosed insomnia), which warrants cautious interpretation of results. For the adverse housing conditions of no central heating; no cooling; moisture, mildew, or mold; and renovations for other than moisture, there was no evidence of multiplicative or additive EMM by age, sex, race and ethnicity, type of current residence, or urbanicity/rurality (Figures 1–3 and 5–6; Supplemental Tables 11-16). For pest exposure, there was some evidence – albeit imprecise and inconsistent across stratum – of relative EMM by type of current residence but little evidence of any other multiplicative or additive EMM otherwise. Specifically, reporting pests was associated with higher prevalence of short sleep duration among individuals who resided in detached houses (PR=1.12 [95% CI: 1.00, 1.25]) and with a lower prevalence among individuals who resided in mobile homes/trailers (PR=0.53 [95% CI: 0.31, 0.91], Wald p_interaction_=0.02). Remaining estimates for individuals in duplexes/triplexes/row- or town-houses or apartments were imprecise and overlapped.

**Figure 2.**
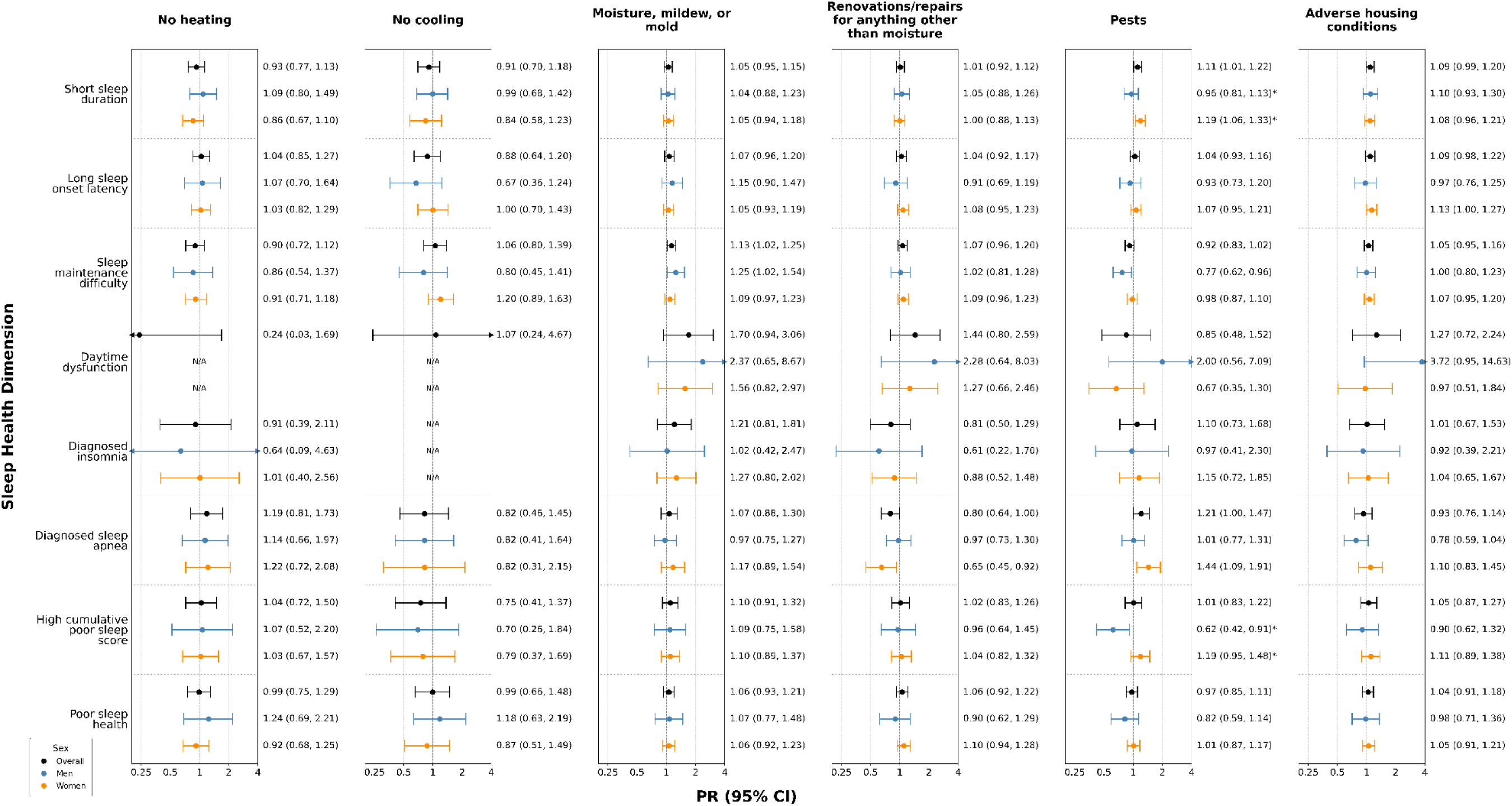
Prevalence ratios and 95% confidence intervals for associations between adverse housing conditions and sleep health dimensions among PEGS participants (n = 3,070), overall and by sex. Models are adjusted for age (years), race and ethnicity (Hispanic or Latino, Non-Hispanic Black, Non-Hispanic White, another race and ethnicity), educational attainment (≤ 12^th^ grade/high school graduate/GED, some college/technical or vocational degree, ≥ Bachelor’s degree), type of current residence (detached house, duplex/triplex or row/town house, apartment, mobile home/trailer, other), urbanicity/rurality of current residence (urban, suburban, small town, rural, other), duration of residency (months), and sleep medication use (yes, no). *Wald p-value for the interaction between pests and sex for short sleep duration = 0.04. *Wald p-value for the interaction between pests and sex for high cumulative poor sleep score = < 0.01.

**Figure 3.**
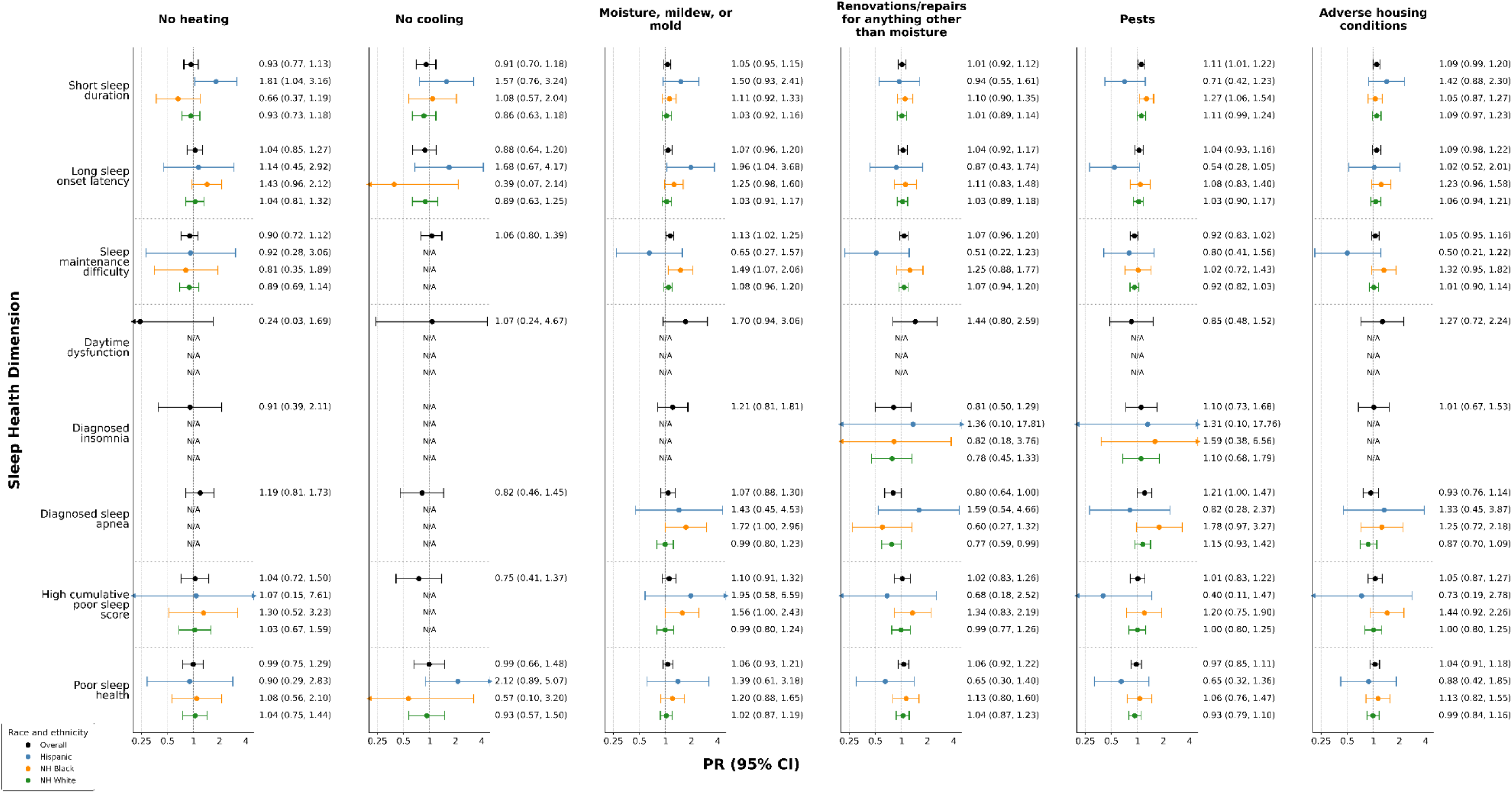
Prevalence ratios and 95% confidence intervals for associations between adverse housing conditions and sleep health dimensions among PEGS participants (n = 3,070), overall and by race and ethnicity. Models are adjusted for age (years), sex (men, women), educational attainment (≤ 12^th^ grade/high school graduate/GED, some college/technical or vocational degree, ≥ Bachelor’s degree), type of current residence (detached house, duplex/triplex or row/town house, apartment, mobile home/trailer, other), urbanicity/rurality of current residence (urban, suburban, small town, rural, other), duration of residency (months), and sleep medication use (yes, no).

##### 3.2.2.2 ‘High’ adverse housing conditions

Based on Wald p-values of cross-product/interaction terms, neither sex, race and ethnicity, nor urbanicity/rurality modified relative associations between ‘high’ vs. ‘low’ adverse housing conditions with sleep health measures (Figures 2–3 and 6). Similarly, there was no evidence of EMM by age, race and ethnicity, type of current residence, or urbanicity/rurality on the additive scale (Supplemental Tables 11, 13, 15-16).

Multiplicative EMM by age and type of current residence – while detected (p_interactions_<0.05; Figures 1 and 5) – were inconsistent, imprecise, and difficult to interpret. Specifically, among individuals <55 years old, ‘high’ vs. ‘low’ adverse housing conditions were associated with a higher prevalence of short sleep duration (PR=1.19 [95% CI: 1.05, 1.34]), while the PR ranged from nearly a 15% lower prevalence to a 13% higher prevalence among individuals aged ≥55 years (PR=0.98 [95% CI: 0.85, 1.13]). For estimates of associations between ‘high’ adverse housing conditions and ‘high’ poor sleep score by type of residence, PRs were imprecise and CIs overlapped across residence types, reducing interpretability of EMM.

#### 3.2.3 EMM by sex

##### 3.2.3.1 Individual housing conditions

There was evidence of EMM by sex for the associations between pests with sleep health on both the multiplicative (Figure 2) and additive (Supplemental Table 12) scales, but results varied by sleep health measure. Despite overlapping CIs, pests were not associated with short sleep duration among men (PR=0.96 [95%: 0.81, 1.13]) but were associated with a higher prevalence of short sleep duration among women (PR=1.19 [95% CI:1.06, 1.33]; Wald p_interaction_=0.04). For associations of pests with ‘high’ cumulative poor sleep score, a lower prevalence was observed among men (PR=0.62 [95% CI:0.42, 0.91]), while an imprecise estimate ranging between a slightly lower (∼5%) to up to 47% higher prevalence was observed among women (PR=1.19 [95% CI:0.95, 1.48]; Wald p_interaction_<0.01). On the additive scale, there was synergistic EMM when comparing associations with pest exposure among women to men, indicating that the combined association between reporting pests and female sex with both diagnosed sleep apnea (RERI=1.02 [95% CI:0.09, 1.95]) and ‘high’ cumulative poor sleep score (RERI=1.42 [95% CI:0.05, 2.79]) were stronger than expected if associations with pest exposure and female sex were considered separately and summed (Supplemental Table 12). EMM by sex was not observed for other individual adverse housing conditions and sleep dimensions.

##### 3.2.3.2 ‘High’ adverse housing conditions

On the additive scale, there was evidence of synergistic EMM comparing associations with diagnosed sleep apnea among women to men (RERI= 1.21 [95% CI: 0.35, 2.07]; Supplemental Table 12): the combined association exceeded the sum of their individual (‘high’ adverse housing conditions and female sex) associations.

#### 3.2.4 EMM by educational attainment

##### 3.2.4.1 Individual adverse housing conditions

Although there was no evidence of multiplicative EMM by educational attainment for any individual housing condition (Figure 4), antagonistic EMM was observed on the additive scale when comparing associations among individuals with lower versus higher educational attainment (Supplemental Table 14). While the CIs of many RERI estimates for associations included zero, these estimates were directionally consistent. Antagonistic EMM was especially consistent when comparing associations among individuals who reported attaining some college/technical/vocational degree vs. ≥Bachelor’s degree given the more precise estimates in these two groups that represented the majority of the sample (∼95% vs. 5.3% reporting ≤high school/GED). For instance, RERI estimates were as follows for the composite ‘poor’ versus ‘favorable’ sleep measure when comparing associations among participants who attained some college/technical/vocational degree vs. ≥Bachelor’s degree: no central heating system RERI=-1.64 [95% CI: -2.88, -0.40]; no cooling system RERI=-0.73 [95% CI: -2.77, 1.31]; moisture, mildew, or mold RERI=-1.84 [95% CI: -2.88, -0.80]; renovations/repairs for other than moisture RERI=-1.66 [95%CI: -2.61, -0.71]; and pests RERI=-1.13 [95% CI: -2.15, -0.11]. Collectively, there was consistent evidence that the combined associations between each individual adverse housing condition and attaining less than a Bachelor’s degree were weaker than would be expected if associations with the housing condition and educational attainment were considered separately and summed.

**Figure 4.**
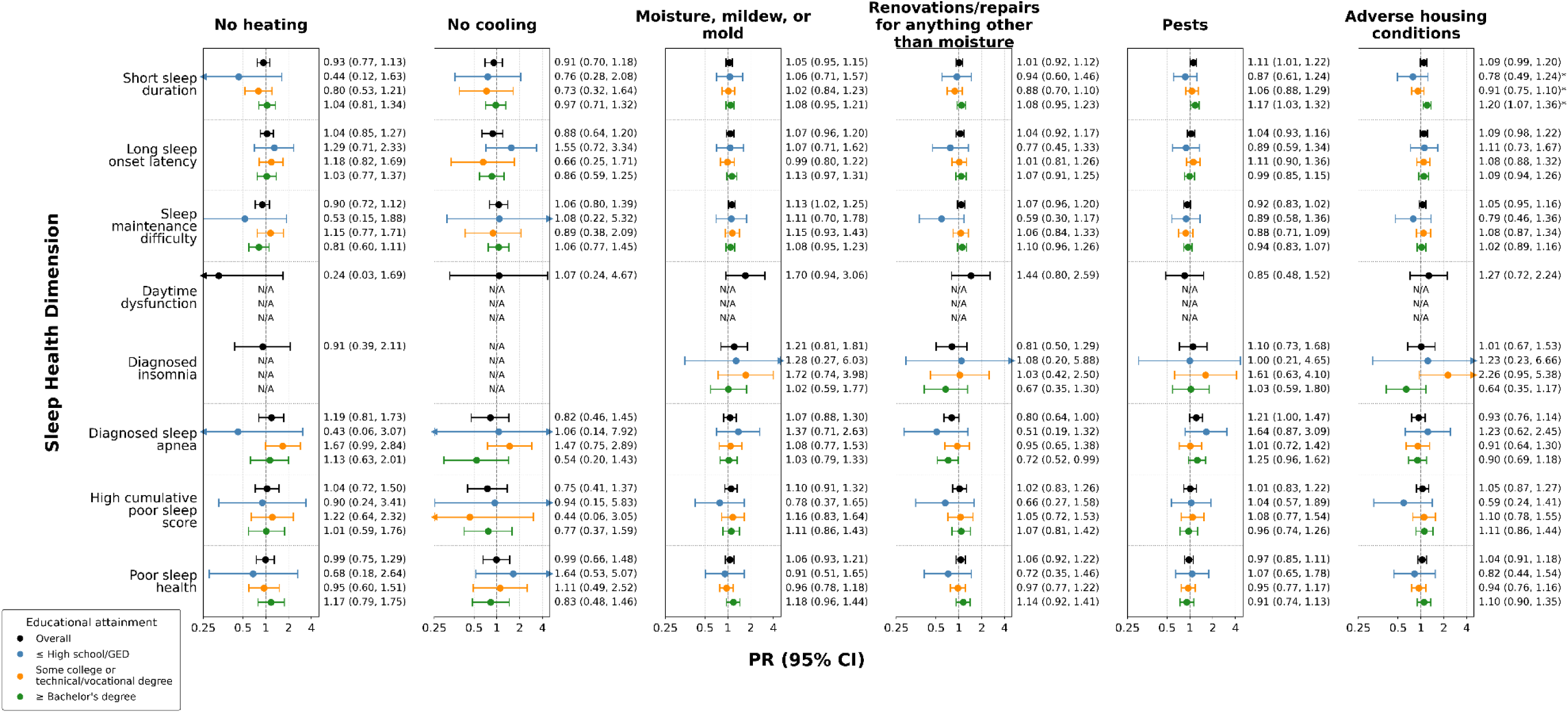
Prevalence ratios and 95% confidence intervals for associations between adverse housing conditions and sleep health dimensions among PEGS participants (n = 3,070), overall and by educational attainment. Models are adjusted for age (years), sex (men, women) race and ethnicity (Hispanic or Latino, Non-Hispanic Black, Non-Hispanic White, another race and ethnicity), type of current residence (detached house, duplex/triplex or row/town house, apartment, mobile home/trailer, other), urbanicity/rurality of current residence (urban, suburban, small town, rural, other), duration of residency (months), and sleep medication use (yes, no). *Wald p-value for the interaction between adverse housing conditions and educational attainment for short sleep duration = 0.02.

**Figure 5.**
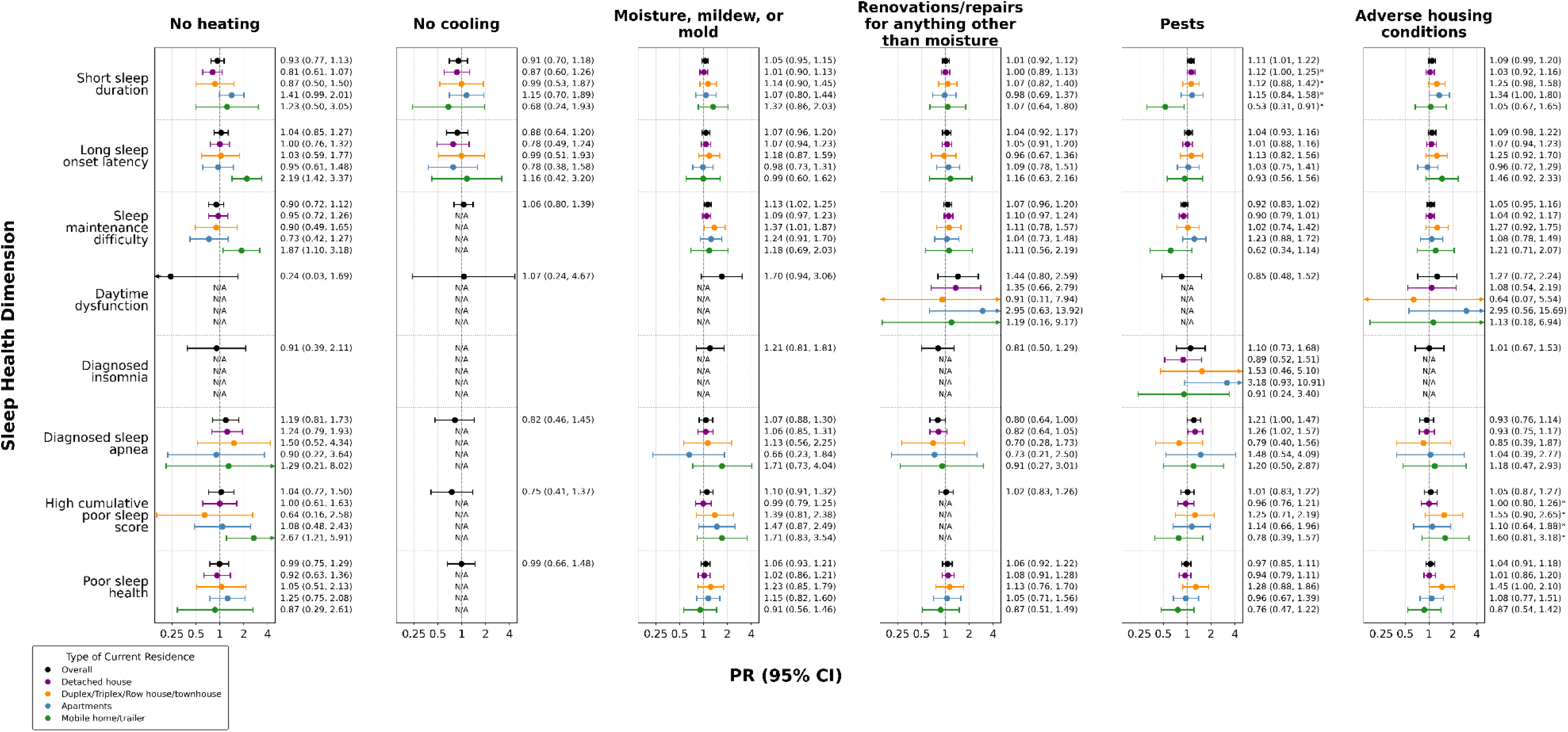
Prevalence ratios and 95% confidence intervals for associations between adverse housing conditions and sleep health dimensions among PEGS participants (n = 3,070), overall and by type of current residence. Models are adjusted for age (years), sex (men, women), race and ethnicity (Hispanic or Latino, Non-Hispanic Black, Non-Hispanic White, another race and ethnicity), educational attainment (≤ 12^th^ grade/high school graduate/GED, some college/technical or vocational degree, ≥ Bachelor’s degree), urbanicity/rurality of current residence (urban, suburban, small town, rural, and other), duration of residency (months), and sleep medication use (yes, no). *Wald p-value for the interaction between pests and type of current residence for short sleep duration = 0.02. *Wald p-value for the interaction between adverse housing conditions and type of current residence for high cumulative poor sleep score = 0.04.

**Figure 6.**
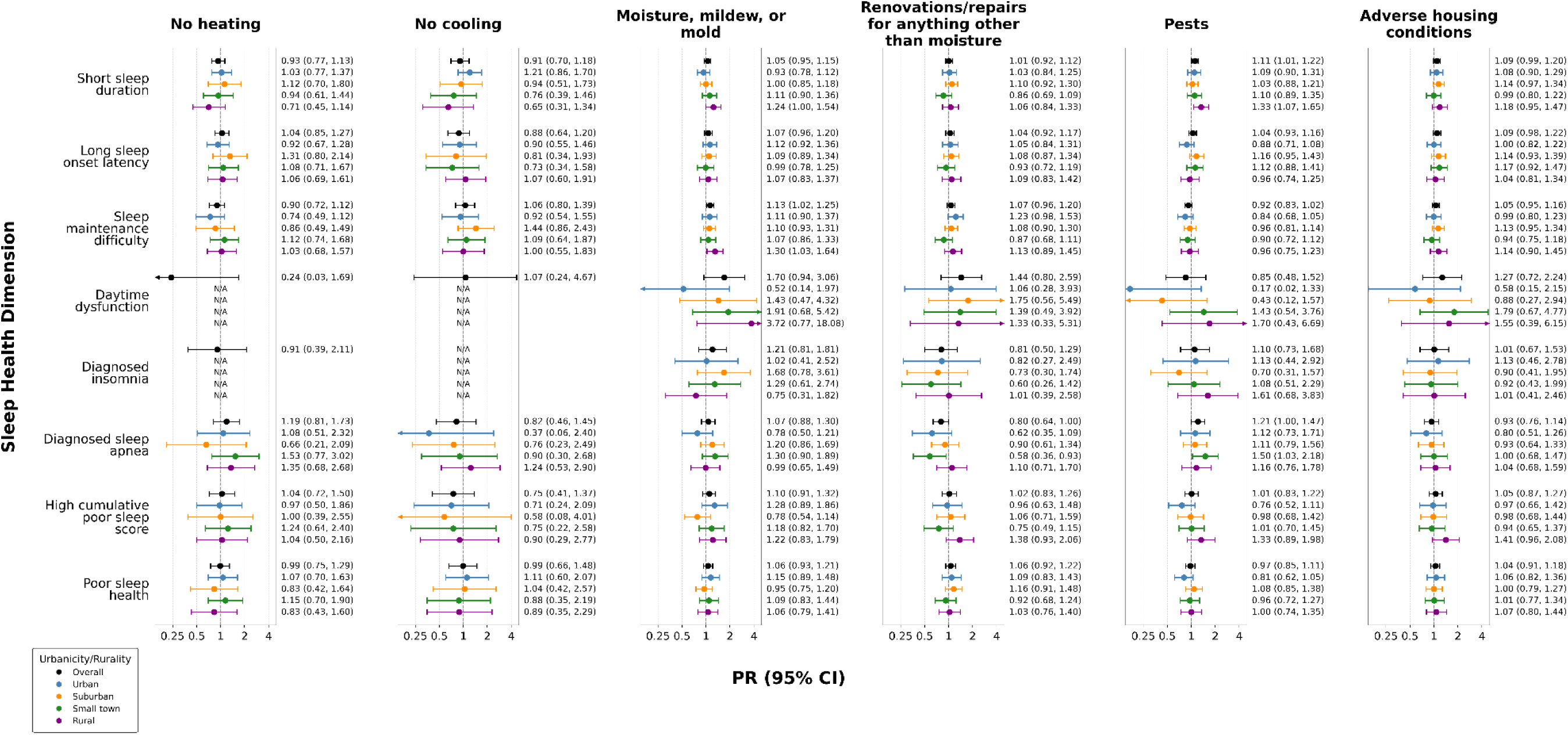
Prevalence ratios and 95% confidence intervals for associations between adverse housing conditions and sleep health dimensions among PEGS participants (n = 3,070), overall and by urbanicity/rurality. Models are adjusted for age (years), sex (men, women), race and ethnicity (Hispanic or Latino, Non-Hispanic Black, Non-Hispanic White, another race and ethnicity), educational attainment (≤ 12^th^ grade/high school graduate/GED, some college/technical or vocational degree, ≥ Bachelor’s degree), type of current residence (detached house, duplex/triplex or row/town house, apartment, mobile home/trailer, other), duration of residency (months), and sleep medication use (yes, no).

##### 3.2.4.2 ‘High’ adverse housing conditions

There was evidence of potential EMM by educational attainment on the association between ‘high’ versus ‘low’ adverse housing conditions with short sleep duration on the multiplicative scale; higher prevalence was observed only among individuals reporting ≥Bachelor’s educational attainment, although CIs overlapped across groups (PR_≤high school/GED_= 0.78 [95% CI: 0.49, 1.24], PR_some college/technical/vocational degree_=0.91 [95% CI: 0.75,1.10], PR_≥Bachelor’s degree_=1.20 [95% CI: 1.07, 1.36]; Wald p_interaction_= 0.02; Figure 4). Antagonistic EMM was also observed for short sleep on the additive scale (RERI_≤high school/GED vs. ≥Bachelor’s degree_=-0.94 [95% CI: -1.48, -0.40] and RERI_some college/technical/vocational degree vs. ≥Bachelor’s degree_= -0.79 [95% CI: -1.33, -0.25]; Supplemental Table 14). Like patterns observed for individual adverse housing conditions, there was also antagonistic EMM for the ‘high’ adverse housing conditions–‘poor’ versus ‘favorable’ sleep associations (RERI_≤high school/GED vs. ≥Bachelor’s degree_= -1.34 [95% CI: -2.25, -0.43] and RERI_some college/technical degree vs. ≥Bachelor’s degree_= -1.65 [95% CI: -2.62, -0.68]). The combined association between ‘high’ adverse housing conditions and attaining less than a Bachelor’s degree was weaker than expected based on the sum of their individual associations.

### 3.3 Sensitivity analysis: Fully-adjusted associations between adverse housing conditions and sleep health stratified by sleep medication use

Associations on the multiplicative scale were generally robust based on sensitivity analyses: data mostly did not support that observed relative associations between adverse housing conditions and sleep health dimensions varied by sleep medication use (Wald p_interactions_> 0.05; Supplemental Table 17). An exception was varied associations with ‘high’ cumulative poor sleep score: among participants who reported sleep medication use, ‘high’ adverse housing conditions was associated with a lower prevalence (PR=0.35 [95% CI:0.27, 0.46]) while ‘high’ adverse housing conditions was associated with higher prevalence (PR=2.51 [95% CI:1.82, 3.46]) among participants reporting no sleep medication use (Wald p_interaction_=0.01).

Associations on the additive scale were less robust to sleep medication use. Antagonistic EMM by sleep medication use versus no use was suggestive on the additive scale, generally indicating that the combined associations between adverse housing conditions – both individual and ‘high’– and sleep medication use with sleep health dimensions were lower than the sum of their individually estimated associations (Supplemental Table 18). For instance, RERI estimates for associations between ‘high’ adverse housing conditions with short sleep duration (-0.69 [95% CI:-1.26, -0.12]), long SOL (-1.11 [95% CI:-1.84, -0.38]), and sleep maintenance difficulty (-0.88 [95% CI:-1.51, -0.25]) suggest that participants reporting sleep medication use versus no use had lower prevalence of these sleep health dimensions beyond the prevalence that would have been observed if adverse housing conditions and sleep medication use were each reported alone.

## 4. DISCUSSION

In this investigation primarily focused on adverse housing conditions in relation to sleep health among an adult population in North Carolina, reported presence of moisture, mildew, or mold and pests were associated with a higher prevalence of short sleep duration and sleep disturbances, including sleep maintenance difficulty, and daytime dysfunction, as well as with reports of diagnosed sleep apnea. Results only partially supported our hypothesis as we found no associations with other adverse housing conditions, including absence of heating and cooling, and weak evidence of associations between housing renovations for other than moisture with sleep. Despite a lack of associations with those individual housing conditions, associations between reporting ‘high’ (≥2 individual) adverse housing conditions with sleep disturbances consistently ranged from around the null to higher prevalence, suggesting the possibility of a true association, albeit imprecise. In sensitivity analyses stratifying by sleep medication use, results were consistent when measured as a ratio (i.e., PRs). However, the combined additive associations of sleep medication use and adverse housing conditions with sleep dimensions were generally smaller than expected, suggesting an antagonistic relationship. Sleep medication use may reduce housing conditions-related prevalence of poor sleep; however, directionality cannot be confirmed in this cross-sectional study.

Pertaining to our second objective, we hypothesized effect measure modification (EMM) by four sociodemographic factors and two residence characteristics. However, our analyses provided limited evidence to support EMM overall. Specifically, findings regarding EMM by age and residence type were inconsistent, suggesting minimal variation in associations by these characteristics. In contrast, some differences were observed in relation to sex, and notably, there was relatively consistent evidence of additive EMM by educational attainment, a measure of SES. For instance, while reports of pests were associated with lower prevalence of a ‘high’ cumulative poor sleep score – a construct reflecting multiple poor sleep dimensions – among men, the PR ranged from near the null to a higher prevalence among women. There was also synergistic EMM by sex when assessing absolute differences in prevalence, suggesting that residing in homes with pests may be disproportionately associated with elevated prevalence of a higher count of poor sleep dimensions among women. Additionally, there was evidence of antagonistic EMM across all individual adverse housing conditions (except for absence of a cooling system) and ‘high’ versus ‘low’ adverse housing conditions with ‘poor’ versus ‘favorable’ sleep health –a construct assessing multiple sleep dimensions–particularly among participants who completed some college/technical/vocational degree versus participants who completed at least a Bachelor’s degree (when sample size resulted in increased precision). Results were qualitatively consistent when comparing additive associations among participants who completed high school or less versus participants who completed at least a Bachelor’s degree. These findings indicate that educational attainment may play a significant role in modifying the relationship between adverse housing conditions and sleep health.

Our mixed findings are generally compatible with recent prior literature on associations between moisture, mildew, or mold; pests; and ‘high’ (multiple) adverse housing conditions with sleep among adults. Like our study, prior studies, though sparse, mostly have reported moisture or dampness, mildew, and/or mold as associated with difficulty maintaining sleep and daytime dysfunction/daytime sleepiness [30, 32, 42, 45]. But studies also suggest associations with other sleep dimensions (e.g., sleep disordered breathing) [29–31, 33, 41, 43–45], which we did not find. Prior studies of pests in relation to sleep were fewer and mostly assessed self-reported sleep problems, with most suggesting associations between pests and sleep disturbances [28, 29, 31, 34, 42]. Those findings are similar to current findings of relationships between pests and reports of short sleep duration; however, unlike our study in which we found associations with higher prevalence of sleep apnea, one study of US adults reported pests as associated with lower prevalence of any sleep disorder [34]. The conflicting findings may be due to differences in specificity of sleep disorders since, for instance, we found no association between pests with insomnia diagnoses. Lastly, although one prior study reported that exterior versus interior housing problems were associated with actigraphy-assessed short sleep duration [40], prior studies of renovations and multiple adverse housing conditions suggest associations with excessive daytime sleepiness, sleep problems [17, 20, 31, 32], consistent with our observations of a likely elevated, albeit imprecise, prevalence of both individual and multiple poor sleep dimensions. Further, several studies also agreed with our findings of disproportionate burdens of adverse housing conditions on the sleep of women compared to men [17, 18, 20, 34]. Additionally, while prior studies did not consider EMM by sleep medication use, the lower-than-expected absolute prevalence of housing-related poor sleep among participants using versus not using sleep medication is expected given that using sleep medication can mitigate sleep disturbances [52].

Our findings were not consistent with prior studies of indoor temperature and sleep, which is likely related to the differences in constructs assessed. Our measure could not capture actual temperatures, which are more frequently investigated in relation to sleep. A relatively larger body of literature demonstrates associations between both cooler and warmer temperatures with poorer sleep dimensions whether measured objectively or subjectively [26, 27, 38]. Fewer studies have investigated central heating or air conditioner use. However, prior literature reviews, including one about US farmers, suggest that air conditioning can improve sleep quality [36, 53]. While the absence of central heating or cooling was not related to any sleep dimensions in the current study, the prevalence of each was also relatively low, reducing the power of the study to detect associations. Further investigations across populations with varying access and usage of temperature control devices, SES, and geographic locations are needed. Additional investigation of variation in relationships between the adverse housing conditions in the current study and sleep by the investigated modifiers in this study is also warranted given the lack of comparable prior studies, which precludes comparisons to prior literature.

Our observations of poorer sleep among individuals who reported moisture, mildew, or mold; pests; and ‘high’ adverse housing conditions and disproportionate associations among women as well as lower than expected associations among individuals with lower educational attainment are likely explained through some key biological, psychological, and environmental pathways. Moisture, mildew, or mold can cause airway inflammation and irritation and contribute to allergic sensitization thereby exacerbating respiratory symptoms, increasing sleep difficulty and fragmented sleep [29, 34, 42, 45]. Even in the absence of respiratory effects, musty odors can yield unpleasant sensory perceptions that can impair sleep quality [29, 33, 45]. In addition to also triggering respiratory responses, pests can contribute to psychological distress, ultimately impacting sleep [28, 29, 34]. Further, ‘high’ cumulative adverse housing conditions can impact sleep through multiple pathways, potentially compounding associations. In fact, a prior study reported a dose-response association between the number of adverse housing conditions and sleep problems [31]. Further, the additional domestic activity such as caring for children within suboptimal environments, higher sensitivity to other adverse housing conditions (e.g., crowding), linkage of housing to sleep through depressive symptoms of which women have been found more susceptible, and suggestion of higher sensitivity to allergen exposures may contribute to exacerbated housing-related burdens on sleep among women compared to men [17, 18, 20]. Regarding observed antagonistic EMM by educational attainment on the additive scale, results may reflect clustering of environmental and SES-related adversity. Populations with lower versus higher SES may have broader co-occurring exposures and stressors [15]; therefore, the reference group among individuals with lower educational attainment may already have elevated prevalence of poor sleep health from unmeasured, correlated exposures. This would result in an attenuated additive contribution of adverse housing conditions, producing the observed weaker associations than expected if adverse housing conditions and educational attainment were independently assessed. More studies are warranted to further investigate both sex and SES differences and contributors to those differences.

Findings of the current study must be interpreted in the context of limitations and strengths. First, the cross-sectional study design precludes causal interpretation of results. Notably, assumptions of causality are necessary when interpreting RERIs [54]; therefore, those findings are considered exploratory and require further investigation. Secondly, data were self-reported and assumptions were made about some missing exposure data, resulting in potential same-source bias and misclassification [55]. The uncertainty of the temporal match between investigated housing conditions and diagnosis of sleep disorders may also have led to misclassification. Third, we did not account for genetics or gene-environment interactions [56], which should be investigated in future research. Fourth, residual confounding may arise since factors like actual use of heating and cooling as well as other adverse housing conditions that have been previously associated with sleep (e.g., household crowding, neighborhood context) were generally not captured in the data and not investigated in the current study [17, 18, 20, 32]. Fourth, we did not adjust for multiple comparisons; however, all tested relationships were hypothesized *a priori*. Therefore, we sought to capture any possible relationship and consider current results hypothesis generating [57]. Lastly, there was limited internal and external generalizability given that included and excluded PEGS participants differed as well as that the analytic sample largely comprised non-Hispanic White women. Despite these limitations, study strengths included use of multiple imputation to address missing data, adjustment for multiple relevant confounders, sensitivity analyses to assess robustness of results, and our addition to prior literature through investigation of effect measure modification on both the multiplicative and additive scales by age, sex, race and ethnicity, educational attainment, type of housing, and urbanicity/rurality.

Despite the cross-sectional design, this study offers public health implications and future research directions. Importantly, housing quality may be an important determinant of sleep alongside the broader context of the neighborhood environment [30, 46, 58–60]. Mitigation of moisture, mold, and pests in particular may promote sleep health, which has implications for overall health and well-being. Further, women may have increased vulnerability to the potential impacts of adverse housing conditions on sleep. Intervention studies that consider home environments, sex differences, and sleep aid use – given varied burdens associated with sleep medication use – could further inform public health promotion strategies. Further, such studies should include longitudinal designs, objective measures of housing conditions and sleep, and examination of mechanisms contributing to associations. Studies should also further assess potential EMM in broader populations. These findings could contribute to translational practice to promote healthy housing and sleep, an essential pillar of public health.

## 5. CONCLUSION

In this study of adult residents of North Carolina, reports of moisture, mildew, or mold; pests; and a cumulative measure of ‘high’ adverse housing conditions in the home were associated with a higher prevalence of sleep disturbances. Further, pest exposure in relation to poor sleep was exacerbated among women compared to men, and ‘high’ adverse housing conditions in relation to poor sleep was attenuated among individuals who reported lower educational attainment, a proxy measure of lower SES. While there was generally little evidence of relationships with other adverse housing conditions and of potential variation by age, race and ethnicity, residence type, and urbanicity/rurality, these results suggest that the indoor housing environment may be an important driver of sleep health, particularly among women. Further, more investigation of the potentially complex role of SES in driving associations are warranted. Future study using longitudinal designs, objective assessments, and generalizable populations is warranted to determine potential benefits of mitigating adverse housing conditions to population sleep health.

## Data Availability

All data produced in the present study are available upon reasonable request to the authors.

## ABBREVIATIONS

CI: Confidence interval
EMM: Effect measure modification
LCA: Latent Class Analysis
PEGS: Personalized Environment and Genes Study
PR: Prevalence ratio
RERI: Relative excess risk due to interaction
SES: Socioeconomic status
SOL: Sleep onset latency

## ACKNOWLEDGEMENTS

The authors wish to thank the PEGS participants.

This work was funded by the Division of Intramural Research at the NIH, National Institute of Environmental Health Sciences (Z1AES103325 (CLJ) and Clinical Research Support Services for the National Institute of Environmental Health Sciences (HHSN273201600002I). The contributions of the NIH authors are considered Works of the United States Government. The findings and conclusions presented in this paper are those of the authors and do not necessarily reflect the views of the NIH or the U.S. Department of Health and Human Services.

## Author Contributions

Conceptualization: CL Jackson

Methodology: SA Gaston, DT Neo, CL Jackson

Formal Analysis: DT. Neo

Data Curation: FS Akhtari

Funding Acquisition: A Motsinger-Reif, CL Jackson

Project administration: CL Jackson, WB Jackson II

Resources: CL Jackson, A Motsinger-Reif

Supervision: CL Jackson

Writing-original draft: SA Gaston, DT Neo

Writing-reviewing and editing: SA Gaston, DT Neo, WB Jackson II, FS Akhtari, DC Fargo, CP Schmitt, JE Hall, MB Fessler, A Motsinger-Reif, CL Jackson

## DISCLOSURE STATEMENT

Financial Disclosure

None

Non-financial Disclosure

None

## DATA STATEMENT

Code can be requested from the corresponding author.

## Supplemental methods

### Latent class analysis

Latent class analysis (LCA) was used to classify participants into groups based on similar sleep patterns. Our analysis included the following six sleep health dimensions: short sleep duration (<7 hours vs. ≥7 hours per night), long sleep onset latency (≥20 minutes vs. <20 minutes), sleep maintenance difficulty (very/fairly often vs. sometimes/almost never/never during the past month), daytime dysfunction (≥3 times vs. <3 times per week), diagnosed insomnia (yes vs. no), and diagnosed sleep apnea (yes vs.no). To identify the ideal number of latent classes, we examined unadjusted models with up to three classes. We compared the goodness-of-fit statistics (i.e., Akaike Information Criterion (AIC), Bayesian Information Criterion (BIC), likelihood-ratio chi-square) and the latent class size based on marginal probabilities (Supplemental Table 2A). We selected the model with the lowest AIC, BIC, and likelihood-ratio chi-square statistic, while maintaining a marginal probability of class membership of at least 5%.^1^ Upon fitting the models with a series of latent classes, we identified the two-class model to have the best model fit statistics. Although the model fit improved with the three-class model, the smallest latent class size based on marginal probabilities was less than 5%. Therefore, we chose the two-class model.

Next, we fit an LCA model adjusting for age (years), sex (men, women), race and ethnicity (Hispanic or Latino, Non-Hispanic Black, Non-Hispanic White, another race and ethnicity), educational attainment (≤12th grade/high school graduate/GED, some college/technical or vocational degree, ≥ Bachelor’s Degree), type of current residence (detached house, duplex/triplex or row/townhouse, apartment, mobile home/trailer, other), urbanicity/rurality of current residence (urban, suburban, small town, rural, other), duration of residency (months), and sleep medication use (yes, no). Supplemental Table 2B shows the mean and standard error (SE) of class membership probabilities, in addition to, the item response probabilities of exhibiting each sleep health dimension conditional on class membership. Participants were assigned to a latent class using the highest posterior probability of class membership. Adjusted results are shown in Supplemental Figure 2. Finally, latent class analysis was performed for each imputation cycle and combined using the *proc mianalyze* procedure in SAS 9.4 (SAS Institute, Cary, NC, USA).

### Summary of latent class variables

We characterized the two latent classes as “favorable” and “poor” sleep health. The probabilities of each class membership were 0.76 and 0.24, respectively. Participants classified as “favorable” sleepers had low probabilities of all sleep health dimensions compared to participants classified as “poor” sleepers. The sleep health dimensions with the largest probability difference between the two latent classes were short sleep duration (“favorable”: 0.26 vs “poor”: 0.69), long sleep onset latency (“favorable”: 0.17 vs. “poor”: 0.69), and sleep maintenance difficulty (“favorable”: 0.21 vs. “poor”: 0.70) (Supplemental Table 2B).

## Supplemental figures

**Supplemental Figure 1.**
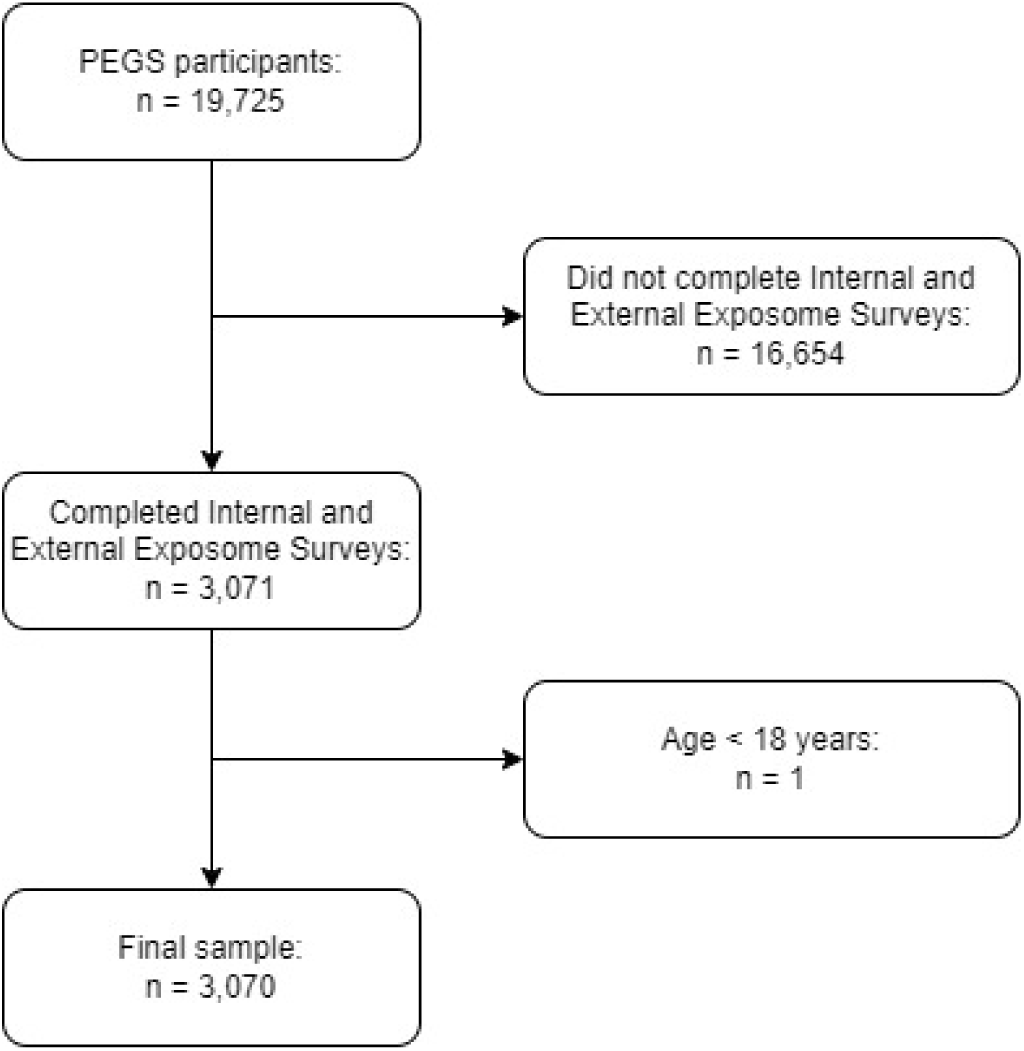
Study population flow chart.

**Supplemental Figure 2.**
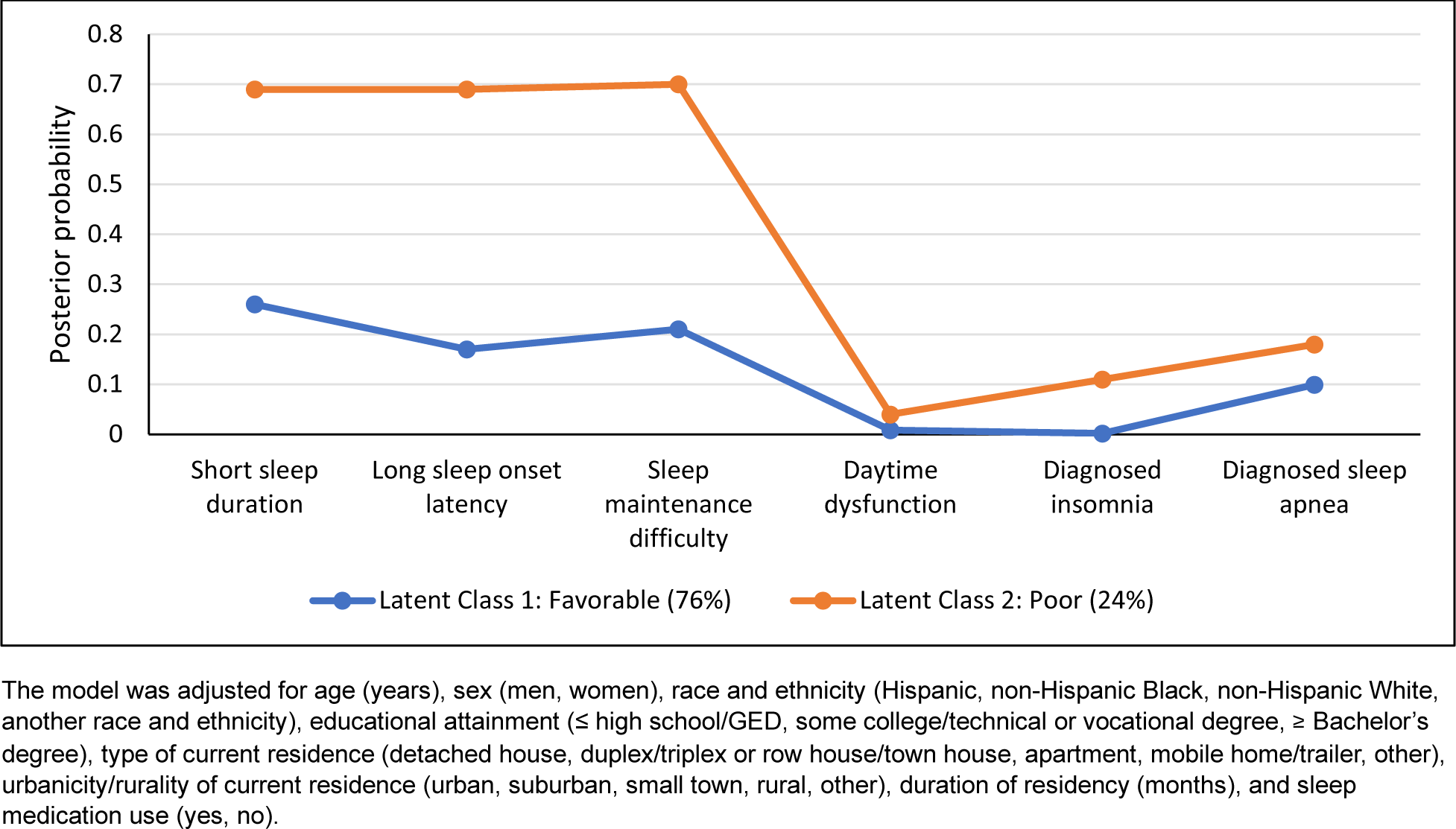
Final adjusted posterior probabilities of latent class membership.

**Supplemental Table 1.** Sociodemographic characteristics, health behaviors, clinical characteristics, and residential characteristics of PEGS participants included and excluded from the analysis.

| **Characteristic** | **Included<br>(n = 3,070)** | **Excluded<br>(n = 16,655)** | **P-value<sup>1</sup>** |
|---|---|---|---|
| Age (years) | 53.4 ± 14.6 | 52.6 ± 14.4 | 0.66 |
| Sex |  |  | <0.01 |
| Men | 954 (31.1) | 6,451 (38.7) |  |
| Women | 2,106 (68.6) | 10,175 (61.1) |  |
| Missing | 10 (0.3) | 29 (0.2) |  |
| Race and ethnicity |  |  | <0.01 |
| Hispanic or Latino | 93 (3.0) | 908 (5.5) |  |
| Non-Hispanic Black | 297 (9.7) | 4,777 (28.7) |  |
| Non-Hispanic White | 2,499 (81.4) | 9,285 (55.7) |  |
| Another race and ethnicity | 173 (5.6) | 1,507 (9.0) |  |
| Missing | 8 (0.3) | 178 (1.1) |  |
| Educational attainment |  |  | <0.01 |
| ≤ High School/GED | 162 (5.3) | 1,401 (8.4) |  |
| Some college/technical or vocational degree | 601 (19.6) | 2,193 (13.2) |  |
| Bachelor's degree or higher | 2,023 (65.9) | 2,998 (18.0) |  |
| Missing | 284 (9.3) | 10,063 (60.4) |  |
| Annual household income |  |  | <0.01 |
| <\$20,000 - \$49,999 | 781 (25.4) | 3,328 (20.0) |  |
| \$50,000 - \$79,999 | 761 (24.8) | 1,490 (8.9) |  |
| ≥\$80,000 | 1,197 (39.0) | 1,561 (9.4) |  |
| Missing | 331 (10.8) | 10,276 (61.7) |  |
| Type of current residence |  |  | 0.39 |
| Detached house | 2,311 (75.3) | 392 (2.4) |  |
| Duplex/triplex or Row house/town house | 290 (9.4) | 63 (0.4) |  |
| Apartment | 298 (9.7) | 56 (0.3) |  |
| Mobile home / trailer | 83 (2.7) | 19 (0.1) |  |
| Other type of housing | 80 (2.6) | 16 (0.1) |  |
| Missing | 8 0.3) | 16,109 (96.7) |  |
| Urbanicity/rurality of current residence |  |  | <0.01 |
| Urban | 698 (22.7) | 119 (0.7) |  |
| Suburban | 1,077 (35.1) | 176 (1.1) |  |
| Small town | 664 (21.6) | 132 (0.8) |  |
| Rural | 563 (18.3) | 104 (0.6) |  |
| Other residence location | 68 (2.2) | 16,124 (96.8) |  |
| Missing | 698 (22.7) | 119 (0.7) |  |
| Duration of residency (months) | 150.6 ± 139.1 | 142.7 ± 142.1 | 0.51 |
| Current smoking |  |  | <0.01 |
| Yes | 198 (6.4) | 954 (5.7) |  |
| No | 2,584 (84.2) | 5,587 (33.5) |  |
| Missing | 288 (9.4) | 10,114 (60.7) |  |
| Current alcohol use |  |  | <0.01 |
| Yes | 1,898 (61.8) | 3,767 (22.6) |  |
| No | 724 (23.6) | 2,106 (12.6) |  |
| Missing | 448 (14.6) | 10,782 (64.7) |  |
| Body Mass Index (BMI, kg/m<sup>2</sup>) |  |  | <0.01 |
| Underweight (<18.5 kg/m<sup>2</sup>) | 43 (1.4) | 79 (0.5) |  |
| Recommended weight (18.5 - < 25 kg/m<sup>2</sup>) | 1,035 (33.7) | 1,932 (11.6) |  |
| Overweight (25 - < 30 kg/m<sup>2</sup>) | 860 (28.0) | 2,096 (12.6) |  |
| Obesity (≥ 30 kg/m<sup>2</sup>) | 834 (27.2) | 2,427 (14.6) |  |
| Missing | 298 (9.7) | 10,121 (60.8) |  |
| Sleep medication use |  |  | <0.01 |
| Yes | 365 (11.9) | 0 (0.0) |  |
| No | 2,661 (86.7) | 1 (0.01) |  |
| Missing | 44 (1.4) | 16,654 (100.0) |  |
| Physical activity<sup>2</sup> |  |  | <0.01 |
| Met physical activity guidelines | 481 (15.7) | 0 (0.0) |  |
| Some physical activity | 2,351 (76.6) | 1 (0.0) |  |
| No physical activity | 216 (7.0) | 0 (0.0) |  |
| Missing | 22 (0.7) | 16,654 (100.0) |  |

Data are presented as mean ± standard deviation or n (%).
<sup>1</sup>Chi-square test or Fisher's exact test p-value are presented to identify statistical differences between included and excluded participants for categorical variables. T-tests are used to identify statistical differences between included and excluded participants for continuous variables.
<sup>2</sup>Individuals reported physical activity responding to three questions: (1) 'Times per week on average spent exercising more than 15 minutes - mild exercise', (2) 'Times per week on average spent exercising more than 15 minutes - moderate exercise', and (3) 'Times per week on average spent exercising more than 15 minutes - strenuous exercise'. Physical activity was defined as 'Met physical activity requirements' if participants reported any combination of having 75 minutes of strenuous exercise or 150 minutes of moderate exercise, 'Some physical activity' if participants reported any amount of exercise less than 75 minutes of strenuous exercise or 150 minutes of moderate exercise, and 'No physical activity if participants reported 0 times per week for mild, moderate, and strenuous exercise.

**Supplemental Table 2.** Derivation of sleep health measures.

| **Sleep Health Measure** | **Survey Question(s)** | **Derivation** |
|---|---|---|
| Short sleep duration | "During the past month, on average, how many hours of actual sleep did you get most nights during the week (Monday – Friday)?" and "During the past month, on average, how many hours of actual sleep did you get most nights during the weekends (Saturday – Sunday)?" | Weighted average of weekday and weekend responses; dichotomized as short (<7 hours) vs. recommended (≥7 hours) |
| Long sleep onset latency (SOL) | "In the past month, how long has it taken you to fall asleep on weekday nights?" and "In the past month, how long has it taken you to fall asleep on weekend nights?"<br>(response options: 1-4 min, 5-19 min, 20-59 min, 1-1.5 hrs, >1.5 hrs) | Dichotomized as 'yes' if responded ≥20 minutes on either question vs. 'no' if responded ≤19 minutes on both questions or ‘no’ to one question with missing data for the other (missingess=0.1%). |
| Sleep maintenance difficulty | "During the past month, on average, how often have you had trouble sleeping because you woke up in the middle of the night or early morning?"<br>(response options: 'very often', 'fairly often', 'sometimes', 'almost never', 'never') | Dichotomized as 'yes' ('very often'/'fairly often') vs. 'no' ('sometimes'/'almost never'/'never'). |
| Daytime dysfunction | "Trouble staying awake during activities in the past month" (response options: 'Not during the past month', 'Less than once per week', '1 or 2 times per week', '3+ times per week') | Dichotomized as 'yes' (≥3 times per week) vs. 'no' (≤2 times per week). |
| Diagnosed insomnia | "Have you ever been told by a doctor or health professional that you have a sleep disorder?" and "What was the sleep disorder?" | Assigned 'yes' if participant reported ‘yes’ in response to the first question and 'insomnia' in response to the follow-up question. |
| Diagnosed sleep apnea | "Have you ever been told by a doctor or health professional that you have a sleep disorder?" and "What was the sleep disorder?" | Assigned 'yes' if participant reported ‘yes’ to the first question and 'sleep apnea' in response to the follow-up question. |
| Cumulative poor sleep score | (Derived from the six survey-based measures above; no single additional question) | Sum of one point per 'yes' response across the six sleep dimensions above (short sleep duration, long SOL, sleep maintenance difficulty, daytime dysfunction, diagnosed insomnia, diagnosed sleep apnea); higher scores indicate poorer sleep. Dichotomized as high (≥3) vs. low (<3). |

**Supplemental Table 3A.** Model fit statistics for unadjusted latent class models using six sleep health dimensions^1^.

| **Number of classes** | **df** | **G<sup>2</sup>** | **G<sup>2</sup>/df** | **AIC** | **BIC** | **Entropy** | **Maximum Log-likelihood** | **Marginal probability of class membership** |
|---|---|---|---|---|---|---|---|---|
| 2 | 50 | 1949.03 | 39.0 | 1975.03 | 2092.29 | 0.61 | -145575.13 | 22.1% |
| 3 | 43 | 925.87 | 21.5 | 965.87 | 1146.27 | 0.71 | -145063.55 | 2.2% |

Abbreviations : AIC = Akaike information criteria; BIC = Bayesian information criteria; df = degrees of freedom; G<sup>2 =</sup> likelihood-ratio chi-square statistic;
<sup>1</sup>Six health dimensions include short sleep duration, long sleep onset latency, sleep maintenance difficulty, daytime dysfunction, diagnosed insomnia, and diagnosed sleep apnea.

**Supplemental Table 3B.** Unadjusted and adjusted probabilities of latent class memberships and item response probabilities representing the likelihood of observing poor sleep health dimensions within each latent class.

|  | **Class 1: Favorable sleep** |  | **Class 2: Poor sleep** |  |
|  | Unadjusted | Adjusted<sup>1</sup> | Unadjusted | Adjusted<sup>1</sup> |
|---|---|---|---|---|
| Mean (SE)<sup>2</sup> | 0.78 (0.01) | 0.76 (0.01) | 0.22 (0.01) | 0.24 (0.01) |
| ***Estimated class-membership probabilities (SE)*** |  |  |  |  |
| Short sleep duration | 0.26 (0.00) | 0.26 (0.00) | 0.75 (0.01) | 0.69 (0.01) |
| Long sleep onset latency | 0.19 (0.00) | 0.17 (0.00) | 0.64 (0.01) | 0.69 (0.01) |
| Sleep maintenance difficulty | 0.20 (0.00) | 0.21 (0.00) | 0.80 (0.01) | 0.70 (0.01) |
| Daytime dysfunction | 0.01 (0.00) | 0.00 (0.00) | 0.11 (0.00) | 0.11 (0.00) |
| Diagnosed insomnia | 0.01 (0.00) | 0.01 (0.00) | 0.04 (0.00) | 0.04 (0.00) |
| Diagnosed sleep apnea | 0.10 (0.00) | 0.10 (0.00) | 0.18 (0.00) | 0.18 (0.00) |

Abbreviation: SE = standard error
<sup>1</sup>Adjusted for age (years), sex (men, women), race and ethnicity (Hispanic or Latino, Non-Hispanic Black, Non-Hispanic White, another race and ethnicity), educational attainment (≤ 12th grade/high school graduate/GED, some college/technical or vocational degree, ≥ Bachelor's Degree), type of current residence (detached house, duplex/triplex or row/townhouse, apartment, mobile home/trailer, other), urbanicity/rurality of current residence (urban, suburban, small town, rural, other), duration of residency (months), and sleep medication use (yes, no).
<sup>2</sup>The mean probability of class membership is calculated based on averaging all individuals' posterior probabilities of class membership.

**Supplemental Table 4.** Sociodemographic characteristics, health behaviors, clinical characteristics, residential characteristics, and sleep health dimensions of PEGS participants (n = 3,070) by housing condition and age.

| **Characteristic** | **Total** | **Heating<sup>1</sup>** |  | **Cooling<sup>2</sup>** |  | **Moisture, mildew, or mold<sup>3</sup>** |  | **Renovations/repairs for anything other than moisture<sup>4</sup>** |  | **Pests<sup>5</sup>** |  | **Adverse housing conditions<sup>6</sup>** |  |
| **< 55 years<sup>7</sup>** |  |  |  |  |  |  |  |  |  |  |  |  |  |
|  |  | **No** | **Yes** | **No** | **Yes** | **Yes** | **No** | **Yes** | **No** | **Yes** | **No** | **High** | **Low** |
|---|---|---|---|---|---|---|---|---|---|---|---|---|---|
| Total | 1,528 (49.8) | 132 (8.7) | 1,391 (91.3) | 77 (5.0) | 1,451 (95.0) | 645 (42.2) | 883 (57.8) | 528 (34.6) | 1,000 (65.4) | 644 (45.1) | 783 (54.9) | 628 (41.1) | 900 (58.9) |
| ***Sociodemographic characteristics*** |  |  |  |  |  |  |  |  |  |  |  |  |  |
| Sex |  |  |  |  |  |  |  |  |  |  |  |  |  |
| Men | 441 (28.9) | 43 (32.6) | 395 (28.4) | 33 (42.9) | 408 (28.1) | 180 (27.9) | 261 (29.6) | 158 (29.9) | 283 (28.3) | 172 (26.7) | 242 (30.9) | 186 (29.6) | 255 (28.3) |
| Women | 1,082 (70.8) | 87 (65.9) | 993 (71.4) | 44 (57.1) | 1,038 (71.5) | 462 (71.6) | 620 (70.2) | 369 (69.9) | 713 (71.3) | 472 (73.3) | 536 (68.5) | 441 (70.2) | 641 (71.2) |
| Missing | 5 (0.3) | 2 (1.5) | 3 (0.2) | 0 (0.0) | 5 (0.3) | 3 (0.5) | 2 (0.2) | 1 (0.2) | 4 (0.4) | 0 (0.0) | 5 (0.6) | 1 (0.2) | 4 (0.4) |
| Race and ethnicity |  |  |  |  |  |  |  |  |  |  |  |  |  |
| Hispanic or Latino | 71 (4.6) | 7 (5.3) | 63 (4.5) | 4 (5.2) | 67 (4.6) | 21 (3.3) | 50 (5.7) | 22 (4.2) | 49 (4.9) | 29 (4.5) | 35 (4.5) | 23 (3.7) | 48 (5.3) |
| Non-Hispanic Black | 173 (11.3) | 9 (6.8) | 162 (11.6) | 3 (3.9) | 170 (11.7) | 71 (11.0) | 102 (11.6) | 37 (7.0) | 136 (13.6) | 79 (12.3) | 76 (9.7) | 59 (9.4) | 114 (12.7) |
| Non-Hispanic White | 1,149 (75.2) | 103 (78.0) | 1,044 (75.1) | 62 (80.5) | 1,087 (74.9) | 493 (76.4) | 656 (74.3) | 425 (80.5) | 724 (72.4) | 486 (75.5) | 599 (76.5) | 489 (77.9) | 660 (73.3) |
| Another race and ethnicity | 132 (8.6) | 13 (9.8) | 119 (8.6) | 8 (10.4) | 124 (8.5) | 58 (9.0) | 74 (8.4) | 43 (8.1) | 89 (8.9) | 50 (7.8) | 70 (8.9) | 57 (9.1) | 75 (8.3) |
| Missing | 3 (0.2) | 0 (0.0) | 3 (0.2) | 0 (0.0) | 3 (0.2) | 2 (0.3) | 1 (0.1) | 1 (0.2) | 2 (0.2) | 0 (0.0) | 3 (0.4) | 0 (0.0) | 3 (0.3) |
| Educational attainment |  |  |  |  |  |  |  |  |  |  |  |  |  |
| ≤ High School/GED | 70 (4.6) | 2 (1.5) | 68 (4.9) | 3 (3.9) | 67 (4.6) | 20 (3.1) | 50 (5.7) | 13 (2.5) | 57 (5.7) | 27 (4.2) | 38 (4.9) | 19 (3.0) | 51 (5.7) |
| Some college/technical or vocational degree | 257 (16.8) | 23 (17.4) | 231 (16.6) | 6 (7.8) | 251 (17.3) | 96 (14.9) | 161 (18.2) | 84 (15.9) | 173 (17.3) | 105 (16.3) | 139 (17.8) | 92 (14.6) | 165 (18.3) |
| ≥ Bachelor’s degree | 1,023 (67.0) | 91 (68.9) | 931 (66.9) | 58 (75.3) | 965 (66.5) | 438 (67.9) | 585 (66.3) | 358 (67.8) | 665 (66.5) | 424 (65.8) | 527 (67.3) | 420 (66.9) | 603 (67.0) |
| Missing | 178 (11.6) | 16 (12.1) | 161 (11.6) | 10 (13.0) | 168 (11.6) | 91 (14.1) | 87 (9.9) | 73 (13.8) | 105 (10.5) | 88 (13.7) | 79 (10.1) | 97 (15.4) | 81 (9.0) |
| Annual household income |  |  |  |  |  |  |  |  |  |  |  |  |  |
| <\$20,000 - \$49,999 | 434 (28.4) | 51 (38.6) | 382 (27.5) | 31 (40.3) | 403 (27.8) | 191 (29.6) | 243 (27.5) | 130 (24.6) | 304 (30.4) | 144 (22.4) | 248 (31.7) | 157 (25.0) | 277 (30.8) |
| \$50,0000 - \$79,999 | 359 (23.5) | 25 (18.9) | 332 (23.9) | 13 (16.9) | 346 (23.8) | 140 (21.7) | 219 (24.8) | 136 (25.8) | 223 (22.3) | 138 (21.4) | 191 (24.4) | 135 (21.5) | 224 (24.9) |
| ≥ \$80,000 | 545 (35.7) | 39 (29.5) | 505 (36.3) | 21 (27.3) | 524 (36.1) | 220 (34.1) | 325 (36.8) | 188 (35.6) | 357 (35.7) | 266 (41.3) | 262 (33.5) | 235 (37.4) | 310 (34.4) |
| Missing | 190 (12.4) | 17 (12.9) | 172 (12.4) | 12 (15.6) | 178 (12.3) | 94 (14.6) | 96 (10.9) | 74 (14.0) | 116 (11.6) | 96 (14.9) | 82 (10.5) | 101 (16.1) | 89 (9.9) |
| ***Residential characteristics*** |  |  |  |  |  |  |  |  |  |  |  |  |  |
| Type of current residence |  |  |  |  |  |  |  |  |  |  |  |  |  |
| Detached house | 1,074 (70.3) | 69 (52.3) | 1,003 (72.1) | 39 (50.6) | 1,035 (71.3) | 440 (68.2) | 634 (71.8) | 403 (76.3) | 671 (67.1) | 482 (74.8) | 553 (70.6) | 446 (71.0) | 628 (69.8) |
| Duplex/triplex or Row house/town house | 181 (11.8) | 16 (12.1) | 164 (11.8) | 14 (18.2) | 167 (11.5) | 76 (11.8) | 105 (11.9) | 54 (10.2) | 127 (12.7) | 63 (9.8) | 105 (13.4) | 65 (10.4) | 116 (12.9) |
| Apartment | 204 (13.4) | 43 (32.6) | 161 (11.6) | 20 (26.0) | 184 (12.7) | 92 (14.3) | 112 (12.7) | 56 (10.6) | 148 (14.8) | 72 (11.2) | 88 (11.2) | 92 (14.6) | 112 (12.4) |
| Mobile home / trailer | 40 (2.6) | 3 (2.3) | 37 (2.7) | 2 (2.6) | 38 (2.6) | 22 (3.4) | 18 (2.0) | 6 (1.1) | 34 (3.4) | 14 (2.2) | 25 (3.2) | 12 (1.9) | 28 (3.1) |
| Other type of residence | 24 (1.6) | 1 (0.8) | 23 (1.7) | 2 (2.6) | 22 (1.5) | 14 (2.2) | 10 (1.1) | 7 (1.3) | 17 (1.7) | 13 (2.0) | 8 (1.0) | 13 (2.1) | 11 (1.2) |
| Missing | 5 (0.3) | 0 (0.0) | 3 (0.2) | 0 (0.0) | 5 (0.3) | 1 (0.2) | 4 (0.5) | 2 (0.4) | 3 (0.3) | 0 (0.0) | 4 (0.5) | 0 (0.0) | 5 (0.6) |
| Urbanicity/Rurality of current residence |  |  |  |  |  |  |  |  |  |  |  |  |  |
| Urban | 398 (26.0) | 65 (49.2) | 333 (23.9) | 33 (42.9) | 365 (25.2) | 186 (28.8) | 212 (24.0) | 132 (25.0) | 266 (26.6) | 156 (24.2) | 208 (26.6) | 179 (28.5) | 219 (24.3) |
| Suburban | 613 (40.1) | 20 (15.2) | 591 (42.5) | 14 (18.2) | 599 (41.3) | 233 (36.1) | 380 (43.0) | 213 (40.3) | 400 (40.0) | 264 (41.0) | 302 (38.6) | 224 (35.7) | 389 (43.2) |
| Small town | 268 (17.5) | 20 (15.2) | 247 (17.8) | 13 (16.9) | 255 (17.6) | 116 (18.0) | 152 (17.2) | 98 (18.6) | 170 (17.0) | 127 (19.7) | 132 (16.9) | 123 (19.6) | 145 (16.1) |
| Rural | 214 (14.0) | 24 (18.2) | 190 (13.7) | 14 (18.2) | 200 (13.8) | 97 (15.0) | 117 (13.3) | 78 (14.8) | 136 (13.6) | 81 (12.6) | 128 (16.3) | 93 (14.8) | 121 (13.4) |
| Other residence location | 16 (1.0) | 3 (2.3) | 13 (0.9) | 3 (3.9) | 13 (0.9) | 6 (0.9) | 10 (1.1) | 3 (0.6) | 13 (1.3) | 9 (1.4) | 6 (0.8) | 5 (0.8) | 11 (1.2) |
| Missing | 19 (1.2) | 0 (0.0) | 17 (1.2) | 0 (0.0) | 19 (1.3) | 7 (1.1) | 12 (1.4) | 4 (0.8) | 15 (1.5) | 7 (1.1) | 7 (0.9) | 4 (0.6) | 15 (1.7) |
| Duration of residency (months) | 87.1 ± 85.8 | 69.8 ± 99.5 | 88.6 ± 84.2 | 59.1 ± 75.0 | 88.6 ± 86.1 | 100.0 ± 88.5 | 77.6 ± 82.6 | 76.9 ± 85.9 | 92.5 ± 85.3 | 96.9 ± 86.6 | 85.5 ± 85.1 | 92.4 ± 88.8 | 83.3 ± 83.4 |
| ***Health behaviors and clinical characteristics*** |  |  |  |  |  |  |  |  |  |  |  |  |  |
| Current smoking |  |  |  |  |  |  |  |  |  |  |  |  |  |
| Yes | 122 (8.0) | 14 (10.6) | 107 (7.7) | 6 (7.8) | 116 (8.0) | 50 (7.8) | 72 (8.2) | 37 (7.0) | 85 (8.5) | 40 (6.2) | 70 (8.9) | 43 (6.8) | 79 (8.8) |
| No | 1,229 (80.4) | 102 (77.3) | 1,123 (80.7) | 61 (79.2) | 1,168 (80.5) | 504 (78.1) | 725 (82.1) | 417 (79.0) | 812 (81.2) | 514 (79.8) | 636 (81.2) | 486 (77.4) | 743 (82.6) |
| Missing | 177 (11.6) | 16 (12.1) | 161 (11.6) | 10 (13.0) | 167 (11.5) | 91 (14.1) | 86 (9.7) | 74 (14.0) | 103 (10.3) | 90 (14.0) | 77 (9.8) | 99 (15.8) | 78 (8.7) |
| Current alcohol use |  |  |  |  |  |  |  |  |  |  |  |  |  |
| Yes | 973 (63.7) | 85 (64.4) | 886 (63.7) | 52 (67.5) | 921 (63.5) | 381 (59.1) | 592 (67.0) | 337 (63.8) | 636 (63.6) | 391 (60.7) | 515 (65.8) | 369 (58.8) | 604 (67.1) |
| No | 310 (20.3) | 27 (20.5) | 280 (20.1) | 14 (18.2) | 296 (20.4) | 143 (22.2) | 167 (18.9) | 98 (18.6) | 212 (21.2) | 135 (21.0) | 158 (20.2) | 136 (21.7) | 174 (19.3) |
| Missing | 245 (16.0) | 20 (15.2) | 225 (16.2) | 11 (14.3) | 234 (16.1) | 121 (18.8) | 124 (14.0) | 93 (17.6) | 152 (15.2) | 118 (18.3) | 110 (14.0) | 123 (19.6) | 122 (13.6) |
| Body Mass Index (BMI, kg/m<sup>2</sup>) |  |  |  |  |  |  |  |  |  |  |  |  |  |
| Underweight (<18.5 kg/m<sup>2</sup>) | 24 (1.6) | 4 (3.0) | 20 (1.4) | 2 (2.6) | 22 (1.5) | 8 (1.2) | 16 (1.8) | 6 (1.1) | 18 (1.8) | 7 (1.1) | 16 (2.0) | 8 (1.3) | 16 (1.8) |
| Recommended weight (18.5 - < 25 kg/m<sup>2</sup>) | 568 (37.2) | 49 (37.1) | 519 (37.3) | 38 (49.4) | 530 (36.5) | 231 (35.8) | 337 (38.2) | 215 (40.7) | 353 (35.3) | 221 (34.3) | 309 (39.5) | 224 (35.7) | 344 (38.2) |
| Overweight (25 - < 30 kg/m<sup>2</sup>) | 356 (23.3) | 31 (23.5) | 323 (23.2) | 11 (14.3) | 345 (23.8) | 144 (22.3) | 212 (24.0) | 128 (24.2) | 228 (22.8) | 145 (22.5) | 183 (23.4) | 142 (22.6) | 214 (23.8) |
| Obesity (≥ 30 kg/m<sup>2</sup>) | 390 (25.5) | 29 (22.0) | 358 (25.7) | 13 (16.9) | 377 (26.0) | 165 (25.6) | 225 (25.5) | 104 (19.7) | 286 (28.6) | 177 (27.5) | 190 (24.3) | 150 (23.9) | 240 (26.7) |
| Missing | 190 (12.4) | 19 (14.4) | 171 (12.3) | 13 (16.9) | 177 (12.2) | 97 (15.0) | 93 (10.5) | 75 (14.2) | 115 (11.5) | 94 (14.6) | 85 (10.9) | 104 (16.6) | 86 (9.6) |
| Sleep medication use |  |  |  |  |  |  |  |  |  |  |  |  |  |
| Yes | 147 (9.6) | 9 (6.8) | 137 (9.8) | 4 (5.2) | 143 (9.9) | 73 (11.3) | 74 (8.4) | 59 (11.2) | 88 (8.8) | 77 (12.0) | 64 (8.2) | 76 (12.1) | 71 (7.9) |
| No | 1,369 (89.6) | 122 (92.4) | 1,244 (89.4) | 72 (93.5) | 1,297 (89.4) | 568 (88.1) | 801 (90.7) | 466 (88.3) | 903 (90.3) | 563 (87.4) | 711 (90.8) | 549 (87.4) | 820 (91.1) |
| Missing | 12 (0.8) | 1 (0.8) | 10 (0.7) | 1 (1.3) | 11 (0.8) | 4 (0.6) | 8 (0.9) | 3 (0.6) | 9 (0.9) | 4 (0.6) | 8 (1.0) | 3 (0.5) | 9 (1.0) |
| Physical activity<sup>8</sup> |  |  |  |  |  |  |  |  |  |  |  |  |  |
| Met physical activity guidelines | 296 (19.4) | 28 (21.2) | 267 (19.2) | 24 (31.2) | 272 (18.7) | 110 (17.1) | 186 (21.1) | 107 (20.3) | 189 (18.9) | 115 (17.9) | 159 (20.3) | 115 (18.3) | 181 (20.1) |
| Some physical activity | 1,131 (74.0) | 95 (72.0) | 1,033 (74.3) | 49 (63.6) | 1,082 (74.6) | 497 (77.1) | 634 (71.8) | 394 (74.6) | 737 (73.7) | 493 (76.6) | 569 (72.7) | 482 (76.8) | 649 (72.1) |
| No physical activity | 94 (6.2) | 7 (5.3) | 87 (6.3) | 4 (5.2) | 90 (6.2) | 33 (5.1) | 61 (6.9) | 23 (4.4) | 71 (7.1) | 35 (5.4) | 49 (6.3) | 27 (4.3) | 67 (7.4) |
| Missing | 7 (0.5) | 2 (1.5) | 4 (0.3) | 0 (0.0) | 7 (0.5) | 5 (0.8) | 2 (0.2) | 4 (0.8) | 3 (0.3) | 1 (0.2) | 6 (0.8) | 4 (0.6) | 3 (0.3) |
| ***Sleep health dimensions*** |  |  |  |  |  |  |  |  |  |  |  |  |  |
| Sleep duration |  |  |  |  |  |  |  |  |  |  |  |  |  |
| Short (< 7 hrs) | 593 (38.8) | 52 (39.4) | 539 (38.7) | 25 (32.5) | 568 (39.1) | 264 (40.9) | 329 (37.3) | 202 (38.3) | 391 (39.1) | 276 (42.9) | 284 (36.3) | 265 (42.2) | 328 (36.4) |
| Recommended (≥7 hrs) | 925 (60.5) | 80 (60.6) | 843 (60.6) | 51 (66.2) | 874 (60.2) | 378 (58.6) | 547 (61.9) | 323 (61.2) | 602 (60.2) | 367 (57.0) | 491 (62.7) | 361 (57.5) | 564 (62.7) |
| Missing | 10 (0.7) | 0 (0.0) | 9 (0.6) | 1 (1.3) | 9 (0.6) | 3 (0.5) | 7 (0.8) | 3 (0.6) | 7 (0.7) | 1 (0.2) | 8 (1.0) | 2 (0.3) | 8 (0.9) |
| Long sleep onset latency |  |  |  |  |  |  |  |  |  |  |  |  |  |
| Yes | 482 (31.5) | 46 (34.8) | 434 (31.2) | 22 (28.6) | 460 (31.7) | 213 (33.0) | 269 (30.5) | 161 (30.5) | 321 (32.1) | 215 (33.4) | 229 (29.2) | 212 (33.8) | 270 (30.0) |
| No | 1,038 (67.9) | 86 (65.2) | 950 (68.3) | 54 (70.1) | 984 (67.8) | 429 (66.5) | 609 (69.0) | 365 (69.1) | 673 (67.3) | 428 (66.5) | 547 (69.9) | 414 (65.9) | 624 (69.3) |
| Missing | 8 (0.5) | 0 (0.0) | 7 (0.5) | 1 (1.3) | 7 (0.5) | 3 (0.5) | 5 (0.6) | 2 (0.4) | 6 (0.6) | 1 (0.2) | 7 (0.9) | 2 (0.3) | 6 (0.7) |
| Sleep maintenance difficulty |  |  |  |  |  |  |  |  |  |  |  |  |  |
| Yes | 468 (30.6) | 33 (25.0) | 434 (31.2) | 23 (29.9) | 445 (30.7) | 222 (34.4) | 246 (27.9) | 163 (30.9) | 305 (30.5) | 199 (30.9) | 242 (30.9) | 205 (32.6) | 263 (29.2) |
| No | 1,041 (68.1) | 98 (74.2) | 940 (67.6) | 51 (66.2) | 990 (68.2) | 417 (64.7) | 624 (70.7) | 361 (68.4) | 680 (68.0) | 440 (68.3) | 529 (67.6) | 418 (66.6) | 623 (69.2) |
| Missing | 19 (1.2) | 1 (0.8) | 17 (1.2) | 3 (3.9) | 16 (1.1) | 6 (0.9) | 13 (1.5) | 4 (0.8) | 15 (1.5) | 5 (0.8) | 12 (1.5) | 5 (0.8) | 14 (1.6) |
| Daytime dysfunction |  |  |  |  |  |  |  |  |  |  |  |  |  |
| Yes | 33 (2.2) | 1 (0.8) | 32 (2.3) | 1 (1.3) | 32 (2.2) | 20 (3.1) | 13 (1.5) | 13 (2.5) | 20 (2.0) | 14 (2.2) | 18 (2.3) | 15 (2.4) | 18 (2.0) |
| No | 1,478 (96.7) | 130 (98.5) | 1,344 (96.6) | 74 (96.1) | 1,404 (96.8) | 618 (95.8) | 860 (97.4) | 510 (96.6) | 968 (96.8) | 624 (96.9) | 754 (96.3) | 608 (96.8) | 870 (96.7) |
| Missing | 17 (1.1) | 1 (0.8) | 15 (1.1) | 2 (2.6) | 15 (1.0) | 7 (1.1) | 10 (1.1) | 5 (0.9) | 12 (1.2) | 6 (0.9) | 11 (1.4) | 5 (0.8) | 12 (1.3) |
| Diagnosed insomnia |  |  |  |  |  |  |  |  |  |  |  |  |  |
| Yes | 48 (3.1) | 5 (3.8) | 42 (3.0) | 0 (0.0) | 48 (3.3) | 26 (4.0) | 22 (2.5) | 15 (2.8) | 33 (3.3) | 24 (3.7) | 21 (2.7) | 23 (3.7) | 25 (2.8) |
| No | 1,471 (96.3) | 127 (96.2) | 1,341 (96.4) | 76 (98.7) | 1,395 (96.1) | 616 (95.5) | 855 (96.8) | 511 (96.8) | 960 (96.0) | 618 (96.0) | 755 (96.4) | 603 (96.0) | 868 (96.4) |
| Missing | 9 (0.6) | 0 (0.0) | 8 (0.6) | 1 (1.3) | 8 (0.6) | 3 (0.5) | 6 (0.7) | 2 (0.4) | 7 (0.7) | 2 (0.3) | 7 (0.9) | 2 (0.3) | 7 (0.8) |
| Diagnosed sleep apnea |  |  |  |  |  |  |  |  |  |  |  |  |  |
| Yes | 128 (8.4) | 13 (9.8) | 115 (8.3) | 5 (6.5) | 123 (8.5) | 56 (8.7) | 72 (8.2) | 38 (7.2) | 90 (9.0) | 62 (9.6) | 58 (7.4) | 54 (8.6) | 74 (8.2) |
| No | 1,391 (91.0) | 119 (90.2) | 1,268 (91.2) | 71 (92.2) | 1,320 (91.0) | 586 (90.9) | 805 (91.2) | 488 (92.4) | 903 (90.3) | 580 (90.1) | 718 (91.7) | 572 (91.1) | 819 (91.0) |
| Missing | 9 (0.6) | 0 (0.0) | 8 (0.6) | 1 (1.3) | 8 (0.6) | 3 (0.5) | 6 (0.7) | 2 (0.4) | 7 (0.7) | 2 (0.3) | 7 (0.9) | 2 (0.3) | 7 (0.8) |
| Cumulative poor sleep score<sup>9</sup> |  |  |  |  |  |  |  |  |  |  |  |  |  |
| High | 183 (12.0) | 17 (12.9) | 165 (11.9) | 6 (7.8) | 177 (12.2) | 89 (13.8) | 94 (10.6) | 60 (11.4) | 123 (12.3) | 90 (14.0) | 87 (11.1) | 85 (13.5) | 98 (10.9) |
| Low | 1,338 (87.6) | 115 (87.1) | 1,220 (87.7) | 70 (90.9) | 1,268 (87.4) | 553 (85.7) | 785 (88.9) | 466 (88.3) | 872 (87.2) | 553 (85.9) | 690 (88.1) | 541 (86.1) | 797 (88.6) |
| Missing | 7 (0.5) | 0 (0.0) | 6 (0.4) | 1 (1.3) | 6 (0.4) | 3 (0.5) | 4 (0.5) | 2 (0.4) | 5 (0.5) | 1 (0.2) | 6 (0.8) | 2 (0.3) | 5 (0.6) |
| Latent class of multidimensional sleep<sup>10,11</sup> |  |  |  |  |  |  |  |  |  |  |  |  |  |
| Favorable sleep | 1,190 (78.2) | 104 (78.8) | 1,084 (78.3) | 64 (83.9) | 1,126 (77.9) | 487 (75.8) | 703 (80.0) | 416 (79.0) | 774 (77.8) | 496 (77.2) | 617 (79.3) | 475 (75.8) | 715 (79.9) |
| Poor sleep | 331 (21.8) | 28 (21.2) | 301 (21.7) | 12 (16.1) | 319 (22.1) | 155 (24.2) | 176 (20.0) | 110 (21.0) | 221 (22.2) | 147 (22.8) | 161 (20.7) | 151 (24.2) | 180 (20.1) |
| **≥ 55 years<sup>12</sup>** |  |  |  |  |  |  |  |  |  |  |  |  |  |
| **Characteristic** | **Total** | **Heating<sup>1</sup>** |  | **Cooling<sup>2</sup>** |  | **Moisture, mildew, or mold<sup>3</sup>** |  | **Renovations/repairs for anything other than moisture<sup>4</sup>** |  | **Pests<sup>5</sup>** |  | **Adverse housing conditions<sup>6</sup>** |  |
|  |  | **No** | **Yes** | **No** | **Yes** | **Yes** | **No** | **Yes** | **No** | **Yes** | **No** | **High** | **Low** |
| Total | 1,542 (50.2) | 78 (5.1) | 1,460 (94.9) | 47 (3.0) | 1,495 (97.0) | 700 (45.5) | 840 (54.5) | 375 (24.3) | 1,167 (75.7) | 636 (42.1) | 875 (57.9) | 556 (36.1) | 986 (63.9) |
| ***Sociodemographic characteristics*** |  |  |  |  |  |  |  |  |  |  |  |  |  |
| Sex |  |  |  |  |  |  |  |  |  |  |  |  |  |
| Men | 513 (33.3) | 24 (30.8) | 488 (33.4) | 17 (36.2) | 496 (33.2) | 215 (30.7) | 297 (35.4) | 122 (32.5) | 391 (33.5) | 216 (34.0) | 291 (33.3) | 177 (31.8) | 336 (34.1) |
| Women | 1,024 (66.4) | 54 (69.2) | 967 (66.2) | 30 (63.8) | 994 (66.5) | 482 (68.9) | 541 (64.4) | 252 (67.2) | 772 (66.2) | 418 (65.7) | 581 (66.4) | 378 (68.0) | 646 (65.5) |
| Missing | 5 (0.3) | 0 (0.0) | 5 (0.3) | 0 (0.0) | 5 (0.3) | 3 (0.4) | 2 (0.2) | 1 (0.3) | 4 (0.3) | 2 (0.3) | 3 (0.3) | 1 (0.2) | 4 (0.4) |
| Race and ethnicity |  |  |  |  |  |  |  |  |  |  |  |  |  |
| Hispanic or Latino | 22 (1.4) | 1 (1.3) | 21 (1.4) | 0 (0.0) | 22 (1.5) | 7 (1.0) | 15 (1.8) | 8 (2.1) | 14 (1.2) | 14 (2.2) | 8 (0.9) | 8 (1.4) | 14 (1.4) |
| Non-Hispanic Black | 124 (8.0) | 6 (7.7) | 118 (8.1) | 3 (6.4) | 121 (8.1) | 49 (7.0) | 75 (8.9) | 28 (7.5) | 96 (8.2) | 53 (8.3) | 67 (7.7) | 46 (8.3) | 78 (7.9) |
| Non-Hispanic White | 1,350 (87.5) | 68 (87.2) | 1,278 (87.5) | 43 (91.5) | 1,307 (87.4) | 623 (89.0) | 725 (86.3) | 325 (86.7) | 1,025 (87.8) | 550 (86.5) | 775 (88.6) | 486 (87.4) | 864 (87.6) |
| Another race and ethnicity | 41 (2.7) | 3 (3.8) | 38 (2.6) | 1 (2.1) | 40 (2.7) | 18 (2.6) | 23 (2.7) | 13 (3.5) | 28 (2.4) | 16 (2.5) | 23 (2.6) | 14 (2.5) | 27 (2.7) |
| Missing | 5 (0.3) | 0 (0.0) | 5 (0.3) | 0 (0.0) | 5 (0.3) | 3 (0.4) | 2 (0.2) | 1 (0.3) | 4 (0.3) | 3 (0.5) | 2 (0.2) | 2 (0.4) | 3 (0.3) |
| Educational attainment |  |  |  |  |  |  |  |  |  |  |  |  |  |
| ≤ High School/GED | 92 (6.0) | 8 (10.3) | 83 (5.7) | 2 (4.3) | 90 (6.0) | 24 (3.4) | 67 (8.0) | 20 (5.3) | 72 (6.2) | 32 (5.0) | 57 (6.5) | 20 (3.6) | 72 (7.3) |
| Some college/technical or vocational degree | 344 (22.3) | 22 (28.2) | 321 (22.0) | 9 (19.1) | 335 (22.4) | 150 (21.4) | 193 (23.0) | 83 (22.1) | 261 (22.4) | 150 (23.6) | 188 (21.5) | 128 (23.0) | 216 (21.9) |
| ≥ Bachelor’s degree | 1,000 (64.9) | 44 (56.4) | 954 (65.3) | 35 (74.5) | 965 (64.5) | 478 (68.3) | 522 (62.1) | 247 (65.9) | 753 (64.5) | 408 (64.2) | 571 (65.3) | 373 (67.1) | 627 (63.6) |
| Missing | 106 (6.9) | 4 (5.1) | 102 (7.0) | 1 (2.1) | 105 (7.0) | 48 (6.9) | 58 (6.9) | 25 (6.7) | 81 (6.9) | 46 (7.2) | 59 (6.7) | 35 (6.3) | 71 (7.2) |
| Annual household income |  |  |  |  |  |  |  |  |  |  |  |  |  |
| <\$20,000 - \$49,999 | 347 (22.5) | 37 (47.4) | 309 (21.2) | 19 (40.4) | 328 (21.9) | 157 (22.4) | 189 (22.5) | 67 (17.9) | 280 (24.0) | 122 (19.2) | 210 (24.0) | 123 (22.1) | 224 (22.7) |
| \$50,0000 - \$79,999 | 402 (26.1) | 13 (16.7) | 389 (26.6) | 8 (17.0) | 394 (26.4) | 177 (25.3) | 225 (26.8) | 101 (26.9) | 301 (25.8) | 170 (26.7) | 228 (26.1) | 137 (24.6) | 265 (26.9) |
| ≥ \$80,000 | 652 (42.3) | 24 (30.8) | 626 (42.9) | 18 (38.3) | 634 (42.4) | 305 (43.6) | 347 (41.3) | 176 (46.9) | 476 (40.8) | 289 (45.4) | 354 (40.5) | 254 (45.7) | 398 (40.4) |
| Missing | 141 (9.1) | 4 (5.1) | 136 (9.3) | 2 (4.3) | 139 (9.3) | 61 (8.7) | 79 (9.4) | 31 (8.3) | 110 (9.4) | 55 (8.6) | 83 (9.5) | 42 (7.6) | 99 (10.0) |
| ***Residential characteristics*** |  |  |  |  |  |  |  |  |  |  |  |  |  |
| Type of current residence |  |  |  |  |  |  |  |  |  |  |  |  |  |
| Detached house | 1,237 (80.2) | 55 (70.5) | 1,180 (80.8) | 35 (74.5) | 1,202 (80.4) | 587 (83.9) | 650 (77.4) | 314 (83.7) | 923 (79.1) | 527 (82.9) | 699 (79.9) | 474 (85.3) | 763 (77.4) |
| Duplex/triplex or Row house/town house | 109 (7.1) | 8 (10.3) | 101 (6.9) | 1 (2.1) | 108 (7.2) | 38 (5.4) | 71 (8.5) | 16 (4.3) | 93 (8.0) | 43 (6.8) | 62 (7.1) | 23 (4.1) | 86 (8.7) |
| Apartment | 94 (6.1) | 6 (7.7) | 87 (6.0) | 4 (8.5) | 90 (6.0) | 36 (5.1) | 57 (6.8) | 22 (5.9) | 72 (6.2) | 32 (5.0) | 51 (5.8) | 26 (4.7) | 68 (6.9) |
| Mobile home / trailer | 43 (2.8) | 1 (1.3) | 42 (2.9) | 0 (0.0) | 43 (2.9) | 19 (2.7) | 24 (2.9) | 5 (1.3) | 38 (3.3) | 16 (2.5) | 27 (3.1) | 11 (2.0) | 32 (3.2) |
| Other type of residence | 56 (3.6) | 7 (9.0) | 49 (3.4) | 5 (10.6) | 51 (3.4) | 20 (2.9) | 36 (4.3) | 17 (4.5) | 39 (3.3) | 17 (2.7) | 34 (3.9) | 20 (3.6) | 36 (3.7) |
| Missing | 3 (0.2) | 1 (1.3) | 1 (0.1) | 2 (4.3) | 1 (0.1) | 0 (0.0) | 2 (0.2) | 1 (0.3) | 2 (0.2) | 1 (0.2) | 2 (0.2) | 2 (0.4) | 1 (0.1) |
| Urbanicity/Rurality of current residence |  |  |  |  |  |  |  |  |  |  |  |  |  |
| Urban | 300 (19.5) | 17 (21.8) | 283 (19.4) | 7 (14.9) | 293 (19.6) | 129 (18.4) | 171 (20.4) | 68 (18.1) | 232 (19.9) | 151 (23.7) | 139 (15.9) | 110 (19.8) | 190 (19.3) |
| Suburban | 464 (30.1) | 8 (10.3) | 455 (31.2) | 8 (17.0) | 456 (30.5) | 229 (32.7) | 235 (28.0) | 102 (27.2) | 362 (31.0) | 193 (30.3) | 268 (30.6) | 163 (29.3) | 301 (30.5) |
| Small town | 396 (25.7) | 24 (30.8) | 371 (25.4) | 17 (36.2) | 379 (25.4) | 178 (25.4) | 218 (26.0) | 103 (27.5) | 293 (25.1) | 166 (26.1) | 219 (25.0) | 147 (26.4) | 249 (25.3) |
| Rural | 349 (22.6) | 27 (34.6) | 322 (22.1) | 13 (27.7) | 336 (22.5) | 151 (21.6) | 198 (23.6) | 97 (25.9) | 252 (21.6) | 117 (18.4) | 227 (25.9) | 126 (22.7) | 223 (22.6) |
| Other residence location | 19 (1.2) | 0 (0.0) | 19 (1.3) | 0 (0.0) | 19 (1.3) | 9 (1.3) | 10 (1.2) | 3 (0.8) | 16 (1.4) | 6 (0.9) | 13 (1.5) | 6 (1.1) | 13 (1.3) |
| Missing | 14 (0.9) | 2 (2.6) | 10 (0.7) | 2 (4.3) | 12 (0.8) | 4 (0.6) | 8 (1.0) | 2 (0.5) | 12 (1.0) | 3 (0.5) | 9 (1.0) | 4 (0.7) | 10 (1.0) |
| Duration of residency (months) | 214.1 ±152.6 | 231.3 ± 194.1 | 213.2 ± 150.1 | 212.1 ± 191.1 | 214.2 ± 151.4 | 241.7 ± 147.7 | 191.2 ± 153.0 | 197.6 ± 144.5 | 219.5 ± 154.8 | 223.4 ± 150.1 | 211.2 ± 153.2 | 237.3 ± 153.9 | 200.8 ±150.4 |
| ***Health behaviors and clinical characteristics*** |  |  |  |  |  |  |  |  |  |  |  |  |  |
| Current smoking |  |  |  |  |  |  |  |  |  |  |  |  |  |
| Yes | 76 (4.9) | 4 (5.1) | 71 (4.9) | 2 (4.3) | 74 (4.9) | 27 (3.9) | 48 (5.7) | 22 (5.9) | 54 (4.6) | 26 (4.1) | 48 (5.5) | 23 (4.1) | 53 (5.4) |
| No | 1,355 (87.9) | 69 (88.5) | 1,283 (87.9) | 43 (91.5) | 1,312 (87.8) | 626 (89.4) | 728 (86.7) | 326 (86.9) | 1,029 (88.2) | 564 (88.7) | 763 (87.2) | 496 (89.2) | 859 (87.1) |
| Missing | 111 (7.2) | 5 (6.4) | 106 (7.3) | 2 (4.3) | 109 (7.3) | 47 (6.7) | 64 (7.6) | 27 (7.2) | 84 (7.2) | 46 (7.2) | 64 (7.3) | 37 (6.7) | 74 (7.5) |
| Current alcohol use |  |  |  |  |  |  |  |  |  |  |  |  |  |
| Yes | 925 (60.0) | 46 (59.0) | 876 (60.0) | 31 (66.0) | 894 (59.8) | 420 (60.0) | 503 (59.9) | 228 (60.8) | 697 (59.7) | 390 (61.3) | 515 (58.9) | 336 (60.4) | 589 (59.7) |
| No | 414 (26.8) | 21 (26.9) | 392 (26.8) | 11 (23.4) | 403 (27.0) | 193 (27.6) | 221 (26.3) | 93 (24.8) | 321 (27.5) | 165 (25.9) | 243 (27.8) | 149 (26.8) | 265 (26.9) |
| Missing | 203 (13.2) | 11 (14.1) | 192 (13.2) | 5 (10.6) | 198 (13.2) | 87 (12.4) | 116 (13.8) | 54 (14.4) | 149 (12.8) | 81 (12.7) | 117 (13.4) | 71 (12.8) | 132 (13.4) |
| Body Mass Index (BMI, kg/m<sup>2</sup>) |  |  |  |  |  |  |  |  |  |  |  |  |  |
| Underweight (<18.5 kg/m<sup>2</sup>) | 19 (1.2) | 1 (1.3) | 18 (1.2) | 0 (0.0) | 19 (1.3) | 11 (1.6) | 8 (1.0) | 7 (1.9) | 12 (1.0) | 7 (1.1) | 12 (1.4) | 9 (1.6) | 10 (1.0) |
| Recommended weight (18.5 - < 25 kg/m<sup>2</sup>) | 467 (30.3) | 23 (29.5) | 444 (30.4) | 17 (36.2) | 450 (30.1) | 222 (31.7) | 245 (29.2) | 110 (29.3) | 357 (30.6) | 178 (28.0) | 278 (31.8) | 168 (30.2) | 299 (30.3) |
| Overweight (25 - < 30 kg/m<sup>2</sup>) | 504 (32.7) | 26 (33.3) | 476 (32.6) | 20 (42.6) | 484 (32.4) | 211 (30.1) | 292 (34.8) | 135 (36.0) | 369 (31.6) | 215 (33.8) | 281 (32.1) | 183 (32.9) | 321 (32.6) |
| Obesity (≥ 30 kg/m<sup>2</sup>) | 444 (28.8) | 23 (29.5) | 419 (28.7) | 8 (17.0) | 436 (29.2) | 205 (29.3) | 238 (28.3) | 99 (26.4) | 345 (29.6) | 191 (30.0) | 242 (27.7) | 159 (28.6) | 285 (28.9) |
| Missing | 108 (7.0) | 5 (6.4) | 103 (7.1) | 2 (4.3) | 106 (7.1) | 51 (7.3) | 57 (6.8) | 24 (6.4) | 84 (7.2) | 45 (7.1) | 62 (7.1) | 37 (6.7) | 71 (7.2) |
| Sleep medication use |  |  |  |  |  |  |  |  |  |  |  |  |  |
| Yes | 218 (14.1) | 5 (6.4) | 213 (14.6) | 4 (8.5) | 214 (14.3) | 94 (13.4) | 124 (14.8) | 62 (16.5) | 156 (13.4) | 106 (16.7) | 110 (12.6) | 75 (13.5) | 143 (14.5) |
| No | 1,292 (83.8) | 70 (89.7) | 1,220 (83.6) | 39 (83.0) | 1,253 (83.8) | 593 (84.7) | 699 (83.2) | 308 (82.1) | 984 (84.3) | 520 (81.8) | 744 (85.0) | 469 (84.4) | 823 (83.5) |
| Missing | 32 (2.1) | 3 (3.8) | 27 (1.8) | 4 (8.5) | 28 (1.9) | 13 (1.9) | 17 (2.0) | 5 (1.3) | 27 (2.3) | 10 (1.6) | 21 (2.4) | 12 (2.2) | 20 (2.0) |
| Physical activity<sup>10</sup> |  |  |  |  |  |  |  |  |  |  |  |  |  |
| Met physical activity guidelines | 185 (12.0) | 10 (12.8) | 175 (12.0) | 9 (19.1) | 176 (11.8) | 80 (11.4) | 105 (12.5) | 42 (11.2) | 143 (12.3) | 67 (10.5) | 112 (12.8) | 59 (10.6) | 126 (12.8) |
| Some physical activity | 1,220 (79.1) | 59 (75.6) | 1,159 (79.4) | 35 (74.5) | 1,185 (79.3) | 563 (80.4) | 657 (78.2) | 304 (81.1) | 916 (78.5) | 514 (80.8) | 684 (78.2) | 450 (80.9) | 770 (78.1) |
| No physical activity | 122 (7.9) | 6 (7.7) | 116 (7.9) | 1 (2.1) | 121 (8.1) | 50 (7.1) | 72 (8.6) | 25 (6.7) | 97 (8.3) | 49 (7.7) | 71 (8.1) | 41 (7.4) | 81 (8.2) |
| Missing | 15 (1.0) | 3 (3.8) | 10 (0.7) | 2 (4.3) | 13 (0.9) | 7 (1.0) | 6 (0.7) | 4 (1.1) | 11 (0.9) | 6 (0.9) | 8 (0.9) | 6 (1.1) | 9 (0.9) |
| ***Sleep health dimensions*** |  |  |  |  |  |  |  |  |  |  |  |  |  |
| Sleep duration |  |  |  |  |  |  |  |  |  |  |  |  |  |
| Short (< 7 hrs) | 520 (33.7) | 20 (25.6) | 498 (34.1) | 14 (29.8) | 506 (33.8) | 231 (33.0) | 288 (34.3) | 124 (33.1) | 396 (33.9) | 220 (34.6) | 286 (32.7) | 184 (33.1) | 336 (34.1) |
| Recommended (≥7 hrs) | 1,012 (65.6) | 58 (74.4) | 953 (65.3) | 32 (68.1) | 980 (65.6) | 464 (66.3) | 548 (65.2) | 250 (66.7) | 762 (65.3) | 412 (64.8) | 583 (66.6) | 369 (66.4) | 643 (65.2) |
| Missing | 10 (0.6) | 0 (0.0) | 9 (0.6) | 1 (2.1) | 9 (0.6) | 5 (0.7) | 4 (0.5) | 1 (0.3) | 9 (0.8) | 4 (0.6) | 6 (0.7) | 3 (0.5) | 7 (0.7) |
| Long sleep onset latency |  |  |  |  |  |  |  |  |  |  |  |  |  |
| Yes | 405 (26.3) | 19 (24.4) | 384 (26.3) | 7 (14.9) | 398 (26.6) | 187 (26.7) | 217 (25.8) | 110 (29.3) | 295 (25.3) | 167 (26.3) | 226 (25.8) | 150 (27.0) | 255 (25.9) |
| No | 1,126 (73.0) | 59 (75.6) | 1,066 (73.0) | 39 (83.0) | 1,087 (72.7) | 508 (72.6) | 618 (73.6) | 264 (70.4) | 862 (73.9) | 465 (73.1) | 642 (73.4) | 403 (72.5) | 723 (73.3) |
| Missing | 11 (0.7) | 0 (0.0) | 10 (0.7) | 1 (2.1) | 10 (0.7) | 5 (0.7) | 5 (0.6) | 1 (0.3) | 10 (0.9) | 4 (0.6) | 7 (0.8) | 3 (0.5) | 8 (0.8) |
| Sleep maintenance difficulty |  |  |  |  |  |  |  |  |  |  |  |  |  |
| Yes | 527 (34.2) | 26 (33.3) | 499 (34.2) | 14 (29.8) | 513 (34.3) | 246 (35.1) | 280 (33.3) | 142 (37.9) | 385 (33.0) | 205 (32.2) | 309 (35.3) | 189 (34.0) | 338 (34.3) |
| No | 989 (64.1) | 51 (65.4) | 937 (64.2) | 30 (63.8) | 959 (64.1) | 440 (62.9) | 549 (65.4) | 232 (61.9) | 757 (64.9) | 422 (66.4) | 549 (62.7) | 358 (64.4) | 631 (64.0) |
| Missing | 26 (1.7) | 1 (1.3) | 24 (1.6) | 3 (6.4) | 23 (1.5) | 14 (2.0) | 11 (1.3) | 1 (0.3) | 25 (2.1) | 9 (1.4) | 17 (1.9) | 9 (1.6) | 17 (1.7) |
| Daytime dysfunction |  |  |  |  |  |  |  |  |  |  |  |  |  |
| Yes | 17 (1.1) | 0 (0.0) | 17 (1.2) | 1 (2.1) | 16 (1.1) | 9 (1.3) | 8 (1.0) | 6 (1.6) | 11 (0.9) | 6 (0.9) | 10 (1.1) | 8 (1.4) | 9 (0.9) |
| No | 1,494 (96.9) | 75 (96.2) | 1,417 (97.1) | 44 (93.6) | 1,450 (97.0) | 674 (96.3) | 819 (97.5) | 365 (97.3) | 1,129 (96.7) | 621 (97.6) | 844 (96.5) | 539 (96.9) | 955 (96.9) |
| Missing | 31 (2.0) | 3 (3.8) | 26 (1.8) | 2 (4.3) | 29 (1.9) | 17 (2.4) | 13 (1.5) | 4 (1.1) | 27 (2.3) | 9 (1.4) | 21 (2.4) | 9 (1.6) | 22 (2.2) |
| Diagnosed insomnia |  |  |  |  |  |  |  |  |  |  |  |  |  |
| Yes | 39 (2.5) | 0 (0.0) | 39 (2.7) | 0 (0.0) | 39 (2.6) | 16 (2.3) | 23 (2.7) | 9 (2.4) | 30 (2.6) | 17 (2.7) | 22 (2.5) | 12 (2.2) | 27 (2.7) |
| No | 1,489 (96.6) | 78 (100.0) | 1,408 (96.4) | 45 (95.7) | 1,444 (96.6) | 677 (96.7) | 811 (96.5) | 365 (97.3) | 1,124 (96.3) | 613 (96.4) | 845 (96.6) | 539 (96.9) | 950 (96.3) |
| Missing | 14 (0.9) | 0 (0.0) | 13 (0.9) | 2 (4.3) | 12 (0.8) | 7 (1.0) | 6 (0.7) | 1 (0.3) | 13 (1.1) | 6 (0.9) | 8 (0.9) | 5 (0.9) | 9 (0.9) |
| Diagnosed sleep apnea |  |  |  |  |  |  |  |  |  |  |  |  |  |
| Yes | 234 (15.2) | 11 (14.1) | 223 (15.3) | 5 (10.6) | 229 (15.3) | 102 (14.6) | 132 (15.7) | 46 (12.3) | 188 (16.1) | 110 (17.3) | 123 (14.1) | 73 (13.1) | 161 (16.3) |
| No | 1,294 (83.9) | 67 (85.9) | 1,224 (83.8) | 40 (85.1) | 1,254 (83.9) | 591 (84.4) | 702 (83.6) | 328 (87.5) | 966 (82.8) | 520 (81.8) | 744 (85.0) | 478 (86.0) | 816 (82.8) |
| Missing | 14 (0.9) | 0 (0.0) | 13 (0.9) | 2 (4.3) | 12 (0.8) | 7 (1.0) | 6 (0.7) | 1 (0.3) | 13 (1.1) | 6 (0.9) | 8 (0.9) | 5 (0.9) | 9 (0.9) |
| Cumulative poor sleep score<sup>11</sup> |  |  |  |  |  |  |  |  |  |  |  |  |  |
| High | 198 (12.8) | 9 (11.5) | 187 (12.8) | 4 (8.5) | 194 (13.0) | 85 (12.1) | 112 (13.3) | 52 (13.9) | 146 (12.5) | 77 (12.1) | 114 (13.0) | 66 (11.9) | 132 (13.4) |
| Low | 1,334 (86.5) | 69 (88.5) | 1,264 (86.6) | 42 (89.4) | 1,292 (86.4) | 610 (87.1) | 724 (86.2) | 322 (85.9) | 1,012 (86.7) | 555 (87.3) | 755 (86.3) | 487 (87.6) | 847 (85.9) |
| Missing | 10 (0.6) | 0 (0.0) | 9 (0.6) | 1 (2.1) | 9 (0.6) | 5 (0.7) | 4 (0.5) | 1 (0.3) | 9 (0.8) | 4 (0.6) | 6 (0.7) | 3 (0.5) | 7 (0.7) |
| Latent class of multidimensional sleep<sup>12,13</sup> |  |  |  |  |  |  |  |  |  |  |  |  |  |
| Favorable sleep | 1,242 (81.1) | 64 (82.1) | 1,177 (81.1) | 40 (87.0) | 1,202 (80.9) | 565 (81.3) | 677 (81.0) | 292 (78.2) | 950 (82.0) | 509 (80.5) | 712 (82.0) | 452 (81.7) | 791 (80.8) |
| Poor sleep | 290 (18.9) | 14 (17.9) | 274 (18.9) | 6 (13.0) | 284 (19.1) | 130 (18.7) | 159 (19.0) | 82 (21.8) | 208 (18.0) | 123 (19.5) | 157 (18.0) | 101 (18.3) | 188 (19.2) |

Data are presented as mean ± standard deviation or n (%).
<sup>1</sup>Absence of a central heating system was assessed by asking participants, 'Does your current residence have a central heating system with ducts that blow air into most rooms?'. Participants responded 'yes' or 'no'.
<sup>2</sup>Absence of a cooling system was assessed by asking participants, 'Do you use air conditioning to cool your current residence?'. Participants responded 'yes' or 'no'.
<sup>3</sup>Moisture, mildew, or mold was assessed by asking participants four questions regarding dampness, mildew odor or musty smell, renovations/repairs due to moisture damage, and presence of mold: '(1) During the past 12 months, has there been water or dampness in your residence from broken pipes, leaks, heavy rain, or floods', dichotomized as 'yes' or 'no'; (2) 'How many weeks in the last 52 weeks (1 year) has your residence had a mildew odor or musty smell', dichotomized as 'yes' for ≥1 week and 'no' for 0 weeks; (3) 'During the time you have lived there, have there been renovations or repairs (due to moisture damage) in your residence?', dichotomized as 'yes' or 'no'; and (4) 'How many weeks in the last 52 weeks (1 year) have you noticed mold in our residence dichotomized as 'yes' for ≥ 1 week and 'no' for 0 weeks. The responses to the prior four questions to capture moisture, mildew, or mold were combined and dichotomized as ‘yes’ if participants responded ‘yes’ or ‘1 or more weeks’ to any of the questions versus ‘no’ if participants responded ‘no’ or ‘0 weeks’ to all the questions. Further, if participants left ≤3 responses blank but reported ‘no’ to at least one question about moisture, mildew, or mold (~4% of observations), response was categorized as ‘no’. If participants did not respond to any of the four questions, moisture, mildew, or mold was coded as missing.
<sup>4</sup>Renovations/repairs for anything other than moisture was assessed by asking participants, 'Other than for moisture damage, has there been painting, wall-papering, or floor refinishing in your current residence during the past 12 months?'. Participants responded 'yes' or 'no'.
<sup>5</sup>Pests was assessed by asking participants, 'During the time you have been living in your current residence, has your residence ever been treated regularly with insecticides or pesticides, either by you or someone else?'. Participants responded 'yes' or 'no'.
<sup>6</sup>Adverse housing conditions is a cumulative measure of all adverse physical housing conditions. This was defined as 'High' if participants reported ≥ 2 housing exposures and 'Low' if participants reported < 2 housing exposures.
<sup>7</sup>Missing housing conditions among < 55 years: 'Heating': 55 years (n = 5); ‘Pests’ (n = 101)
<sup>8</sup>Individuals reported physical activity responding to three questions: (1) 'Times per week on average spent exercising more than 15 minutes - mild exercise', (2) 'Times per week on average spent exercising more than 15 minutes - moderate exercise', and (3) 'Times per week on average spent exercising more than 15 minutes - strenuous exercise'. Physical activity was defined as 'Met physical activity requirements' if participants reported any combination of having 75 minutes of strenuous exercise or 150 minutes of moderate exercise, 'Some physical activity' if participants reported any amount of exercise less than 75 minutes of strenuous exercise or 150 minutes of moderate exercise, and 'No physical activity if participants reported 0 times per week for mild, moderate, and strenuous exercise.
<sup>9</sup>Cumulative poor sleep score was derived by allotting one point per sleep dimension. High poor sleep score was defined as having a score of ≥ 3 sleep health dimensions. Low poor sleep score was defined as having a score of < 3 sleep health dimensions.
<sup>10</sup>The sum counts may not match the total N because pooled estimates are based on averaged class proportions across imputations. Pooled results reflect averaged proportions rather than raw counts.
<sup>11</sup>Multiple imputation was applied only to the covariates in the latent class model. Since latent class indicators were not imputed, individuals missing all latent class indicators could not be assigned a posterior class probability and as such, were excluded from the latent class frequency counts.
<sup>12</sup>Missing housing conditions among ≥ 55 years: ‘Heating’ (n = 4); ‘Moisture, mildew, or mold’ (n =2 ); ‘Pests’ (n = 31)

**Supplemental Table 5.** Sociodemographic characteristics, health behaviors, clinical characteristics, residential characteristics, and sleep health dimensions of PEGS participants (n = 3,070) by housing conditions and sex^1^.

| **Characteristic** | **Total** | **Heating<sup>2</sup>** |  | **Cooling<sup>3</sup>** |  | **Moisture, mildew, or mold<sup>4</sup>** |  | **Renovations/repairs for anything other than moisture<sup>5</sup>** |  | **Pests<sup>6</sup>** |  | **Adverse housing conditions<sup>7</sup>** |  |
|---|---|---|---|---|---|---|---|---|---|---|---|---|---|
| **Men<sup>8</sup>** |  |  |  |  |  |  |  |  |  |  |  |  |  |
|  |  | **No** | **Yes** | **No** | **Yes** | **Yes** | **No** | **Yes** | **No** | **Yes** | **No** | **High** | **Low** |
| Total | 954 (31.2) | 67 (7.1) | 883 (92.9) | 50 (5.2) | 904 (94.8) | 395 (41.4) | 558 (58.6) | 280 (29.4) | 674 (70.6) | 388 (42.1) | 533 (57.9) | 363 (38.1) | 591 (61.9) |
| ***Sociodemographic characteristics*** |  |  |  |  |  |  |  |  |  |  |  |  |  |
| Age (years) | 55.1 ± 15.1 | 46.7 ± 16.3 | 55.8 ± 14.8 | 47.2 ± 16.5 | 55.5 ± 14.9 | 55.6 ± 14.6 | 54.7 ± 15.4 | 51.7 ± 14.2 | 56.5 ± 15.2 | 56.1 ± 14.5 | 55.2 ± 15.1 | 53.7 ± 15.0 | 56.0 ± 15.1 |
| Race and ethnicity |  |  |  |  |  |  |  |  |  |  |  |  |  |
| Hispanic or Latino | 32 (3.4) | 4 (6.0) | 28 (3.2) | 3 (6.0) | 29 (3.2) | 9 (2.3) | 23 (4.1) | 12 (4.3) | 20 (3.0) | 17 (4.4) | 12 (2.3) | 12 (3.3) | 20 (3.4) |
| Non-Hispanic Black | 75 (7.9) | 4 (6.0) | 70 (7.9) | 4 (8.0) | 71 (7.9) | 25 (6.3) | 50 (9.0) | 15 (5.4) | 60 (8.9) | 40 (10.3) | 29 (5.4) | 26 (7.2) | 49 (8.3) |
| Non-Hispanic White | 798 (83.6) | 55 (82.1) | 740 (83.8) | 38 (76.0) | 760 (84.1) | 341 (86.3) | 456 (81.7) | 244 (87.1) | 554 (82.2) | 312 (80.4) | 466 (87.4) | 306 (84.3) | 492 (83.2) |
| Another race and ethnicity | 49 (5.1) | 4 (6.0) | 45 (5.1) | 5 (10.0) | 44 (4.9) | 20 (5.1) | 29 (5.2) | 9 (3.2) | 40 (5.9) | 19 (4.9) | 26 (4.9) | 19 (5.2) | 30 (5.1) |
| Missing | 0 (0.0) | 0 (0.0) | 0 (0.0) | 0 (0.0) | 0 (0.0) | 0 (0.0) | 0 (0.0) | 0 (0.0) | 0 (0.0) | 0 (0.0) | 0 (0.0) | 0 (0.0) | 0 (0.0) |
| Educational attainment |  |  |  |  |  |  |  |  |  |  |  |  |  |
| ≤ High School/GED | 45 (4.7) | 2 (3.0) | 42 (4.8) | 3 (6.0) | 42 (4.6) | 9 (2.3) | 35 (6.3) | 10 (3.6) | 35 (5.2) | 18 (4.6) | 26 (4.9) | 11 (3.0) | 34 (5.8) |
| Some college/technical or vocational degree | 173 (18.1) | 10 (14.9) | 162 (18.3) | 9 (18.0) | 164 (18.1) | 62 (15.7) | 111 (19.9) | 47 (16.8) | 126 (18.7) | 71 (18.3) | 98 (18.4) | 59 (16.3) | 114 (19.3) |
| ≥ Bachelor’s degree | 625 (65.5) | 45 (67.2) | 579 (65.6) | 32 (64.0) | 593 (65.6) | 269 (68.1) | 356 (63.8) | 180 (64.3) | 445 (66.0) | 245 (63.1) | 357 (67.0) | 238 (65.6) | 387 (65.5) |
| Missing | 111 (11.6) | 10 (14.9) | 100 (11.3) | 6 (12.0) | 105 (11.6) | 55 (13.9) | 56 (10.0) | 43 (15.4) | 68 (10.1) | 54 (13.9) | 52 (9.8) | 55 (15.2) | 56 (9.5) |
| Annual household income |  |  |  |  |  |  |  |  |  |  |  |  |  |
| <\$20,000 - \$49,999 | 185 (19.4) | 25 (37.3) | 160 (18.1) | 19 (38.0) | 166 (18.4) | 67 (17.0) | 118 (21.1) | 40 (14.3) | 145 (21.5) | 62 (16.0) | 108 (20.3) | 62 (17.1) | 123 (20.8) |
| \$50,0000 - \$79,999 | 233 (24.4) | 10 (14.9) | 222 (25.1) | 8 (16.0) | 225 (24.9) | 87 (22.0) | 146 (26.2) | 70 (25.0) | 163 (24.2) | 94 (24.2) | 133 (25.0) | 78 (21.5) | 155 (26.2) |
| ≥ \$80,000 | 410 (43.0) | 21 (31.3) | 388 (43.9) | 15 (30.0) | 395 (43.7) | 180 (45.6) | 230 (41.2) | 126 (45.0) | 284 (42.1) | 174 (44.8) | 229 (43.0) | 163 (44.9) | 247 (41.8) |
| Missing | 126 (13.2) | 11 (16.4) | 113 (12.8) | 8 (16.0) | 118 (13.1) | 61 (15.4) | 64 (11.5) | 44 (15.7) | 82 (12.2) | 58 (14.9) | 63 (11.8) | 60 (16.5) | 66 (11.2) |
| ***Residential characteristics*** |  |  |  |  |  |  |  |  |  |  |  |  |  |
| Type of current residence |  |  |  |  |  |  |  |  |  |  |  |  |  |
| Detached house | 761 (79.8) | 34 (50.7) | 726 (82.2) | 30 (60.0) | 731 (80.9) | 329 (83.3) | 432 (77.4) | 231 (82.5) | 530 (78.6) | 323 (83.2) | 424 (79.5) | 293 (80.7) | 468 (79.2) |
| Duplex/triplex or Row house/town house | 67 (7.0) | 8 (11.9) | 58 (6.6) | 3 (6.0) | 64 (7.1) | 21 (5.3) | 46 (8.2) | 16 (5.7) | 51 (7.6) | 26 (6.7) | 38 (7.1) | 18 (5.0) | 49 (8.3) |
| Apartment | 87 (9.1) | 23 (34.3) | 63 (7.1) | 13 (26.0) | 74 (8.2) | 35 (8.9) | 51 (9.1) | 21 (7.5) | 66 (9.8) | 24 (6.2) | 49 (9.2) | 40 (11.0) | 47 (8.0) |
| Mobile home / trailer | 17 (1.8) | 1 (1.5) | 16 (1.8) | 2 (4.0) | 15 (1.7) | 2 (0.5) | 15 (2.7) | 3 (1.1) | 14 (2.1) | 7 (1.8) | 9 (1.7) | 4 (1.1) | 13 (2.2) |
| Other type of residence | 19 (2.0) | 1 (1.5) | 18 (2.0) | 2 (4.0) | 17 (1.9) | 8 (2.0) | 11 (2.0) | 7 (2.5) | 12 (1.8) | 8 (2.1) | 11 (2.1) | 8 (2.2) | 11 (1.9) |
| Missing | 3 (0.3) | 0 (0.0) | 2 (0.2) | 0 (0.0) | 3 (0.3) | 0 (0.0) | 3 (0.5) | 2 (0.7) | 1 (0.1) | 0 (0.0) | 2 (0.4) | 0 (0.0) | 3 (0.5) |
| Urbanicity/Rurality of current residence |  |  |  |  |  |  |  |  |  |  |  |  |  |
| Urban | 229 (24.0) | 34 (50.7) | 195 (22.1) | 20 (40.0) | 209 (23.1) | 95 (24.1) | 134 (24.0) | 63 (22.5) | 166 (24.6) | 89 (22.9) | 129 (24.2) | 92 (25.3) | 137 (23.2) |
| Suburban | 369 (38.7) | 10 (14.9) | 357 (40.4) | 10 (20.0) | 359 (39.7) | 159 (40.3) | 210 (37.6) | 110 (39.3) | 259 (38.4) | 153 (39.4) | 202 (37.9) | 135 (37.2) | 234 (39.6) |
| Small town | 186 (19.5) | 9 (13.4) | 177 (20.0) | 10 (20.0) | 176 (19.5) | 65 (16.5) | 121 (21.7) | 46 (16.4) | 140 (20.8) | 79 (20.4) | 102 (19.1) | 63 (17.4) | 123 (20.8) |
| Rural | 155 (16.2) | 13 (19.4) | 142 (16.1) | 8 (16.0) | 147 (16.3) | 70 (17.7) | 85 (15.2) | 56 (20.0) | 99 (14.7) | 62 (16.0) | 90 (16.9) | 68 (18.7) | 87 (14.7) |
| Other residence location | 6 (0.6) | 1 (1.5) | 5 (0.6) | 1 (2.0) | 5 (0.6) | 2 (0.5) | 4 (0.7) | 1 (0.4) | 5 (0.7) | 1 (0.3) | 5 (0.9) | 1 (0.3) | 5 (0.8) |
| Missing | 9 (0.9) | 0 (0.0) | 7 (0.8) | 1 (2.0) | 8 (0.9) | 4 (1.0) | 4 (0.7) | 4 (1.4) | 5 (0.7) | 4 (1.0) | 5 (0.9) | 4 (1.1) | 5 (0.8) |
| Duration of residency (months) | 157.4 ± 141.7 | 111.1 ± 161.8 | 161.1 ± 139.6 | 113.8 ± 171.6 | 159.8 ± 139.6 | 178.1 ± 140.6 | 142.8 ± 140.8 | 140.0 ± 122.5 | 164.6 ± 148.4 | 176.5 ± 147.9 | 150.2 ± 136.5 | 167.0 ± 145.1 | 151.3 ± 139.3 |
| ***Health behaviors and clinical characteristics*** |  |  |  |  |  |  |  |  |  |  |  |  |  |
| Current smoking |  |  |  |  |  |  |  |  |  |  |  |  |  |
| Yes | 58 (6.1) | 5 (7.5) | 51 (5.8) | 4 (8.0) | 54 (6.0) | 20 (5.1) | 37 (6.6) | 14 (5.0) | 44 (6.5) | 20 (5.2) | 33 (6.2) | 16 (4.4) | 42 (7.1) |
| No | 783 (82.1) | 51 (76.1) | 730 (82.7) | 39 (78.0) | 744 (82.3) | 320 (81.0) | 463 (83.0) | 222 (79.3) | 561 (83.2) | 314 (80.9) | 446 (83.7) | 290 (79.9) | 493 (83.4) |
| Missing | 113 (11.8) | 11 (16.4) | 102 (11.6) | 7 (14.0) | 106 (11.7) | 55 (13.9) | 58 (10.4) | 44 (15.7) | 69 (10.2) | 54 (13.9) | 54 (10.1) | 57 (15.7) | 56 (9.5) |
| Current alcohol use |  |  |  |  |  |  |  |  |  |  |  |  |  |
| Yes | 594 (62.3) | 52 (77.6) | 540 (61.2) | 39 (78.0) | 555 (61.4) | 234 (59.2) | 359 (64.3) | 164 (58.6) | 430 (63.8) | 227 (58.5) | 344 (64.5) | 216 (59.5) | 378 (64.0) |
| No | 207 (21.7) | 4 (6.0) | 201 (22.8) | 5 (10.0) | 202 (22.3) | 86 (21.8) | 121 (21.7) | 59 (21.1) | 148 (22.0) | 92 (23.7) | 112 (21.0) | 76 (20.9) | 131 (22.2) |
| Missing | 153 (16.0) | 11 (16.4) | 142 (16.1) | 6 (12.0) | 147 (16.3) | 75 (19.0) | 78 (14.0) | 57 (20.4) | 96 (14.2) | 69 (17.8) | 77 (14.4) | 71 (19.6) | 82 (13.9) |
| Body Mass Index (BMI, kg/m<sup>2</sup>) |  |  |  |  |  |  |  |  |  |  |  |  |  |
| Underweight (<18.5 kg/m<sup>2</sup>) | 4 (0.4) | 1 (1.5) | 3 (0.3) | 0 (0.0) | 4 (0.4) | 1 (0.3) | 3 (0.5) | 1 (0.4) | 3 (0.4) | 2 (0.5) | 2 (0.4) | 2 (0.6) | 2 (0.3) |
| Recommended weight (18.5 - < 25 kg/m<sup>2</sup>) | 255 (26.7) | 19 (28.4) | 236 (26.7) | 19 (38.0) | 236 (26.1) | 106 (26.8) | 149 (26.7) | 77 (27.5) | 178 (26.4) | 86 (22.2) | 159 (29.8) | 95 (26.2) | 160 (27.1) |
| Overweight (25 - < 30 kg/m<sup>2</sup>) | 333 (34.9) | 20 (29.9) | 311 (35.2) | 12 (24.0) | 321 (35.5) | 132 (33.4) | 201 (36.0) | 96 (34.3) | 237 (35.2) | 138 (35.6) | 186 (34.9) | 121 (33.3) | 212 (35.9) |
| Obesity (≥ 30 kg/m<sup>2</sup>) | 243 (25.5) | 13 (19.4) | 228 (25.8) | 10 (20.0) | 233 (25.8) | 96 (24.3) | 146 (26.2) | 62 (22.1) | 181 (26.9) | 108 (27.8) | 127 (23.8) | 86 (23.7) | 157 (26.6) |
| Missing | 119 (12.5) | 14 (20.9) | 105 (11.9) | 9 (18.0) | 110 (12.2) | 60 (15.2) | 59 (10.6) | 44 (15.7) | 75 (11.1) | 54 (13.9) | 59 (11.1) | 59 (16.3) | 60 (10.2) |
| Sleep medication use |  |  |  |  |  |  |  |  |  |  |  |  |  |
| Yes | 85 (8.9) | 3 (4.5) | 82 (9.3) | 4 (8.0) | 81 (9.0) | 32 (8.1) | 53 (9.5) | 29 (10.4) | 56 (8.3) | 41 (10.6) | 43 (8.1) | 32 (8.8) | 53 (9.0) |
| No | 854 (89.5) | 63 (94.0) | 788 (89.2) | 43 (86.0) | 811 (89.7) | 358 (90.6) | 496 (88.9) | 249 (88.9) | 605 (89.8) | 344 (88.7) | 478 (89.7) | 327 (90.1) | 527 (89.2) |
| Missing | 15 (1.6) | 1 (1.5) | 13 (1.5) | 3 (6.0) | 12 (1.3) | 5 (1.3) | 9 (1.6) | 2 (0.7) | 13 (1.9) | 3 (0.8) | 12 (2.3) | 4 (1.1) | 11 (1.9) |
| Physical activity<sup>9</sup> |  |  |  |  |  |  |  |  |  |  |  |  |  |
| Met physical activity guidelines | 194 (20.3) | 16 (23.9) | 177 (20.0) | 14 (28.0) | 180 (19.9) | 68 (17.2) | 126 (22.6) | 62 (22.1) | 132 (19.6) | 74 (19.1) | 111 (20.8) | 69 (19.0) | 125 (21.2) |
| Some physical activity | 690 (72.3) | 48 (71.6) | 640 (72.5) | 32 (64.0) | 658 (72.8) | 295 (74.7) | 395 (70.8) | 199 (71.1) | 491 (72.8) | 286 (73.7) | 385 (72.2) | 267 (73.6) | 423 (71.6) |
| No physical activity | 60 (6.3) | 2 (3.0) | 58 (6.6) | 3 (6.0) | 57 (6.3) | 27 (6.8) | 33 (5.9) | 15 (5.4) | 45 (6.7) | 23 (5.9) | 33 (6.2) | 22 (6.1) | 38 (6.4) |
| Missing | 10 (1.0) | 1 (1.5) | 8 (0.9) | 1 (2.0) | 9 (1.0) | 5 (1.3) | 4 (0.7) | 4 (1.4) | 6 (0.9) | 5 (1.3) | 4 (0.8) | 5 (1.4) | 5 (0.8) |
| ***Sleep health dimensions*** |  |  |  |  |  |  |  |  |  |  |  |  |  |
| Sleep duration |  |  |  |  |  |  |  |  |  |  |  |  |  |
| Short (< 7 hrs) | 353 (37.0) | 27 (40.3) | 323 (36.6) | 19 (38.0) | 334 (36.9) | 146 (37.0) | 206 (36.9) | 106 (37.9) | 247 (36.6) | 144 (37.1) | 195 (36.6) | 142 (39.1) | 211 (35.7) |
| Recommended (≥7 hrs) | 591 (61.9) | 40 (59.7) | 550 (62.3) | 30 (60.0) | 561 (62.1) | 246 (62.3) | 345 (61.8) | 172 (61.4) | 419 (62.2) | 241 (62.1) | 332 (62.3) | 218 (60.1) | 373 (63.1) |
| Missing | 10 (1.0) | 0 (0.0) | 10 (1.1) | 1 (2.0) | 9 (1.0) | 3 (0.8) | 7 (1.3) | 2 (0.7) | 8 (1.2) | 3 (0.8) | 6 (1.1) | 3 (0.8) | 7 (1.2) |
| Long sleep onset latency |  |  |  |  |  |  |  |  |  |  |  |  |  |
| Yes | 198 (20.8) | 16 (23.9) | 180 (20.4) | 8 (16.0) | 190 (21.0) | 85 (21.5) | 112 (20.1) | 55 (19.6) | 143 (21.2) | 78 (20.1) | 109 (20.5) | 74 (20.4) | 124 (21.0) |
| No | 746 (78.2) | 51 (76.1) | 693 (78.5) | 41 (82.0) | 705 (78.0) | 307 (77.7) | 439 (78.7) | 223 (79.6) | 523 (77.6) | 307 (79.1) | 417 (78.2) | 286 (78.8) | 460 (77.8) |
| Missing | 10 (1.0) | 0 (0.0) | 10 (1.1) | 1 (2.0) | 9 (1.0) | 3 (0.8) | 7 (1.3) | 2 (0.7) | 8 (1.2) | 3 (0.8) | 7 (1.3) | 3 (0.8) | 7 (1.2) |
| Sleep maintenance difficulty |  |  |  |  |  |  |  |  |  |  |  |  |  |
| Yes | 257 (26.9) | 15 (22.4) | 240 (27.2) | 10 (20.0) | 247 (27.3) | 120 (30.4) | 136 (24.4) | 76 (27.1) | 181 (26.9) | 91 (23.5) | 159 (29.8) | 97 (26.7) | 160 (27.1) |
| No | 680 (71.3) | 52 (77.6) | 626 (70.9) | 37 (74.0) | 643 (71.1) | 270 (68.4) | 410 (73.5) | 202 (72.1) | 478 (70.9) | 292 (75.3) | 363 (68.1) | 261 (71.9) | 419 (70.9) |
| Missing | 17 (1.8) | 0 (0.0) | 17 (1.9) | 3 (6.0) | 14 (1.5) | 5 (1.3) | 12 (2.2) | 2 (0.7) | 15 (2.2) | 5 (1.3) | 11 (2.1) | 5 (1.4) | 12 (2.0) |
| Daytime dysfunction |  |  |  |  |  |  |  |  |  |  |  |  |  |
| Yes | 10 (1.0) | 0 (0.0) | 10 (1.1) | 0 (0.0) | 10 (1.1) | 6 (1.5) | 4 (0.7) | 5 (1.8) | 5 (0.7) | 6 (1.5) | 4 (0.8) | 7 (1.9) | 3 (0.5) |
| No | 926 (97.1) | 66 (98.5) | 856 (96.9) | 47 (94.0) | 879 (97.2) | 382 (96.7) | 543 (97.3) | 272 (97.1) | 654 (97.0) | 376 (96.9) | 517 (97.0) | 350 (96.4) | 576 (97.5) |
| Missing | 18 (1.9) | 1 (1.5) | 17 (1.9) | 3 (6.0) | 15 (1.7) | 7 (1.8) | 11 (2.0) | 3 (1.1) | 15 (2.2) | 6 (1.5) | 12 (2.3) | 6 (1.7) | 12 (2.0) |
| Diagnosed insomnia |  |  |  |  |  |  |  |  |  |  |  |  |  |
| Yes | 21 (2.2) | 1 (1.5) | 19 (2.2) | 0 (0.0) | 21 (2.3) | 8 (2.0) | 13 (2.3) | 5 (1.8) | 16 (2.4) | 9 (2.3) | 11 (2.1) | 8 (2.2) | 13 (2.2) |
| No | 921 (96.5) | 66 (98.5) | 852 (96.5) | 48 (96.0) | 873 (96.6) | 383 (97.0) | 537 (96.2) | 273 (97.5) | 648 (96.1) | 375 (96.6) | 514 (96.4) | 351 (96.7) | 570 (96.4) |
| Missing | 12 (1.3) | 0 (0.0) | 12 (1.4) | 2 (4.0) | 10 (1.1) | 4 (1.0) | 8 (1.4) | 2 (0.7) | 10 (1.5) | 4 (1.0) | 8 (1.5) | 4 (1.1) | 8 (1.4) |
| Diagnosed sleep apnea |  |  |  |  |  |  |  |  |  |  |  |  |  |
| Yes | 177 (18.6) | 10 (14.9) | 167 (18.9) | 6 (12.0) | 171 (18.9) | 68 (17.2) | 109 (19.5) | 48 (17.1) | 129 (19.1) | 76 (19.6) | 96 (18.0) | 54 (14.9) | 123 (20.8) |
| No | 765 (80.2) | 57 (85.1) | 704 (79.7) | 42 (84.0) | 723 (80.0) | 323 (81.8) | 441 (79.0) | 230 (82.1) | 535 (79.4) | 308 (79.4) | 429 (80.5) | 305 (84.0) | 460 (77.8) |
| Missing | 12 (1.3) | 0 (0.0) | 12 (1.4) | 2 (4.0) | 10 (1.1) | 4 (1.0) | 8 (1.4) | 2 (0.7) | 10 (1.5) | 4 (1.0) | 8 (1.5) | 4 (1.1) | 8 (1.4) |
| Cumulative poor sleep score<sup>10</sup> |  |  |  |  |  |  |  |  |  |  |  |  |  |
| High | 99 (10.4) | 7 (10.4) | 90 (10.2) | 4 (8.0) | 95 (10.5) | 40 (10.1) | 58 (10.4) | 28 (10.0) | 71 (10.5) | 32 (8.2) | 64 (12.0) | 35 (9.6) | 64 (10.8) |
| Low | 846 (88.7) | 60 (89.6) | 784 (88.8) | 45 (90.0) | 801 (88.6) | 352 (89.1) | 494 (88.5) | 250 (89.3) | 596 (88.4) | 353 (91.0) | 463 (86.9) | 325 (89.5) | 521 (88.2) |
| Missing | 9 (0.9) | 0 (0.0) | 9 (1.0) | 1 (2.0) | 8 (0.9) | 3 (0.8) | 6 (1.1) | 2 (0.7) | 7 (1.0) | 3 (0.8) | 6 (1.1) | 3 (0.8) | 6 (1.0) |
| Latent class of multidimensional sleep<sup>11,12</sup> |  |  |  |  |  |  |  |  |  |  |  |  |  |
| Favorable sleep | 832 (87.8) | 57 (84.5) | 773 (88.2) | 41 (83.3) | 791 (88.0) | 348 (88.3) | 484 (87.6) | 246 (88.4) | 586 (87.5) | 340 (88.2) | 464 (87.7) | 316 (87.8) | 516 (87.8) |
| Poor sleep | 116 (12.2) | 10 (15.5) | 103 (11.8) | 8 (16.7) | 108 (12.0) | 46 (11.7) | 69 (12.4) | 32 (11.6) | 84 (12.5) | 46 (11.8) | 65 (12.3) | 44 (12.2) | 72 (12.2) |
| **Women13** |  |  |  |  |  |  |  |  |  |  |  |  |  |
| **Characteristic** | **Total** | **Heating<sup>2</sup>** |  | **Cooling<sup>3</sup>** |  | **Moisture, mildew, or mold<sup>4</sup>** |  | **Renovations/repairs for anything other than moisture<sup>5</sup>** |  | **Pests<sup>6</sup>** |  | **Adverse housing conditions<sup>7</sup>** |  |
|  |  | **No** | **Yes** | **No** | **Yes** | **Yes** | **No** | **Yes** | **No** | **Yes** | **No** | **High** | **Low** |
| Total | 2,106 (68.8) | 141 (6.7) | 1,960 (93.3) | 74 (3.5) | 2,032 (96.5) | 944 (44.8) | 1,161 (55.2) | 621 (29.5) | 1,485 (70.5) | 890 (44.3) | 1,117 (55.7) | 819 (38.9) | 1,287 (61.1) |
| ***Sociodemographic characteristics*** |  |  |  |  |  |  |  |  |  |  |  |  |  |
| Age (years) | 52.6 ± 14.3 | 49.3 ± 14.8 | 52.8 ± 14.2 | 50.3 ± 15.4 | 52.6 ± 14.2 | 53.6 ± 13.9 | 51.7 ± 14.5 | 49.4 ± 14.0 | 53.9 ± 14.2 | 52.6 ± 14.1 | 53.3 ± 14.1 | 52.0 ± 14.1 | 52.9 ± 14.4 |
| Race and ethnicity |  |  |  |  |  |  |  |  |  |  |  |  |  |
| Hispanic or Latino | 61 (2.9) | 4 (2.8) | 56 (2.9) | 1 (1.4) | 60 (3.0) | 19 (2.0) | 42 (3.6) | 18 (2.9) | 43 (2.9) | 26 (2.9) | 31 (2.8) | 19 (2.3) | 42 (3.3) |
| Non-Hispanic Black | 222 (10.5) | 11 (7.8) | 210 (10.7) | 2 (2.7) | 220 (10.8) | 95 (10.1) | 127 (10.9) | 50 (8.1) | 172 (11.6) | 92 (10.3) | 114 (10.2) | 79 (9.6) | 143 (11.1) |
| Non-Hispanic White | 1,699 (80.7) | 114 (80.9) | 1,582 (80.7) | 67 (90.5) | 1,632 (80.3) | 774 (82.0) | 924 (79.6) | 506 (81.5) | 1,193 (80.3) | 724 (81.3) | 906 (81.1) | 668 (81.6) | 1,031 (80.1) |
| Another race and ethnicity | 123 (5.8) | 12 (8.5) | 111 (5.7) | 4 (5.4) | 119 (5.9) | 55 (5.8) | 68 (5.9) | 47 (7.6) | 76 (5.1) | 47 (5.3) | 66 (5.9) | 52 (6.3) | 71 (5.5) |
| Missing | 1 (0.0) | 0 (0.0) | 1 (0.1) | 0 (0.0) | 1 (0.0) | 1 (0.1) | 0 (0.0) | 0 (0.0) | 1 (0.1) | 1 (0.1) | 0 (0.0) | 1 (0.1) | 0 (0.0) |
| Educational attainment |  |  |  |  |  |  |  |  |  |  |  |  |  |
| ≤ High School/GED | 117 (5.6) | 8 (5.7) | 109 (5.6) | 2 (2.7) | 115 (5.7) | 35 (3.7) | 82 (7.1) | 23 (3.7) | 94 (6.3) | 41 (4.6) | 69 (6.2) | 28 (3.4) | 89 (6.9) |
| Some college/technical or vocational degree | 427 (20.3) | 34 (24.1) | 390 (19.9) | 6 (8.1) | 421 (20.7) | 184 (19.5) | 242 (20.8) | 120 (19.3) | 307 (20.7) | 184 (20.7) | 228 (20.4) | 161 (19.7) | 266 (20.7) |
| ≥ Bachelor’s degree | 1,395 (66.2) | 89 (63.1) | 1,304 (66.5) | 61 (82.4) | 1,334 (65.6) | 644 (68.2) | 751 (64.7) | 425 (68.4) | 970 (65.3) | 587 (66.0) | 738 (66.1) | 554 (67.6) | 841 (65.3) |
| Missing | 167 (7.9) | 10 (7.1) | 157 (8.0) | 5 (6.8) | 162 (8.0) | 81 (8.6) | 86 (7.4) | 53 (8.5) | 114 (7.7) | 78 (8.8) | 82 (7.3) | 76 (9.3) | 91 (7.1) |
| Annual household income |  |  |  |  |  |  |  |  |  |  |  |  |  |
| <\$20,000 - \$49,999 | 595 (28.3) | 62 (44.0) | 531 (27.1) | 31 (41.9) | 564 (27.8) | 280 (29.7) | 314 (27.0) | 157 (25.3) | 438 (29.5) | 204 (22.9) | 349 (31.2) | 217 (26.5) | 378 (29.4) |
| \$50,0000 - \$79,999 | 527 (25.0) | 27 (19.1) | 499 (25.5) | 13 (17.6) | 514 (25.3) | 230 (24.4) | 297 (25.6) | 167 (26.9) | 360 (24.2) | 214 (24.0) | 285 (25.5) | 194 (23.7) | 333 (25.9) |
| ≥ \$80,000 | 785 (37.3) | 42 (29.8) | 741 (37.8) | 24 (32.4) | 761 (37.5) | 343 (36.3) | 442 (38.1) | 238 (38.3) | 547 (36.8) | 381 (42.8) | 385 (34.5) | 326 (39.8) | 459 (35.7) |
| Missing | 199 (9.4) | 10 (7.1) | 189 (9.6) | 6 (8.1) | 193 (9.5) | 91 (9.6) | 108 (9.3) | 59 (9.5) | 140 (9.4) | 91 (10.2) | 98 (8.8) | 82 (10.0) | 117 (9.1) |
| ***Residential characteristics*** |  |  |  |  |  |  |  |  |  |  |  |  |  |
| Type of current residence |  |  |  |  |  |  |  |  |  |  |  |  |  |
| Detached house | 1,544 (73.3) | 89 (63.1) | 1,452 (74.1) | 44 (59.5) | 1,500 (73.8) | 695 (73.6) | 849 (73.1) | 485 (78.1) | 1,059 (71.3) | 684 (76.9) | 824 (73.8) | 626 (76.4) | 918 (71.3) |
| Duplex/triplex or Row house/town house | 222 (10.5) | 16 (11.3) | 206 (10.5) | 12 (16.2) | 210 (10.3) | 93 (9.9) | 129 (11.1) | 53 (8.5) | 169 (11.4) | 80 (9.0) | 128 (11.5) | 70 (8.5) | 152 (11.8) |
| Apartment | 209 (9.9) | 25 (17.7) | 184 (9.4) | 11 (14.9) | 198 (9.7) | 91 (9.6) | 118 (10.2) | 57 (9.2) | 152 (10.2) | 80 (9.0) | 88 (7.9) | 77 (9.4) | 132 (10.3) |
| Mobile home / trailer | 66 (3.1) | 3 (2.1) | 63 (3.2) | 0 (0.0) | 66 (3.2) | 39 (4.1) | 27 (2.3) | 8 (1.3) | 58 (3.9) | 23 (2.6) | 43 (3.8) | 19 (2.3) | 47 (3.7) |
| Other type of residence | 60 (2.8) | 7 (5.0) | 53 (2.7) | 5 (6.8) | 55 (2.7) | 25 (2.6) | 35 (3.0) | 17 (2.7) | 43 (2.9) | 22 (2.5) | 30 (2.7) | 25 (3.1) | 35 (2.7) |
| Missing | 5 (0.2) | 1 (0.7) | 2 (0.1) | 2 (2.7) | 3 (0.1) | 1 (0.1) | 3 (0.3) | 1 (0.2) | 4 (0.3) | 1 (0.1) | 4 (0.4) | 2 (0.2) | 3 (0.2) |
| Urbanicity/Rurality of current residence |  |  |  |  |  |  |  |  |  |  |  |  |  |
| Urban | 466 (22.1) | 47 (33.3) | 419 (21.4) | 20 (27.0) | 446 (21.9) | 217 (23.0) | 249 (21.4) | 137 (22.1) | 329 (22.2) | 217 (24.4) | 216 (19.3) | 195 (23.8) | 271 (21.1) |
| Suburban | 705 (33.5) | 18 (12.8) | 686 (35.0) | 12 (16.2) | 693 (34.1) | 302 (32.0) | 403 (34.7) | 203 (32.7) | 502 (33.8) | 304 (34.2) | 365 (32.7) | 252 (30.8) | 453 (35.2) |
| Small town | 476 (22.6) | 34 (24.1) | 440 (22.4) | 20 (27.0) | 456 (22.4) | 228 (24.2) | 248 (21.4) | 155 (25.0) | 321 (21.6) | 214 (24.0) | 247 (22.1) | 207 (25.3) | 269 (20.9) |
| Rural | 406 (19.3) | 38 (27.0) | 368 (18.8) | 19 (25.7) | 387 (19.0) | 177 (18.8) | 229 (19.7) | 119 (19.2) | 287 (19.3) | 135 (15.2) | 264 (23.6) | 151 (18.4) | 255 (19.8) |
| Other residence location | 29 (1.4) | 2 (1.4) | 27 (1.4) | 2 (2.7) | 27 (1.3) | 13 (1.4) | 16 (1.4) | 5 (0.8) | 24 (1.6) | 14 (1.6) | 14 (1.3) | 10 (1.2) | 19 (1.5) |
| Missing | 24 (1.1) | 2 (1.4) | 20 (1.0) | 1 (1.4) | 23 (1.1) | 7 (0.7) | 16 (1.4) | 2 (0.3) | 22 (1.5) | 6 (0.7) | 11 (1.0) | 4 (0.5) | 20 (1.6) |
| Duration of residency (months) | 147.8 ± 138.0 | 139.4 ± 162.5 | 148.3 ± 136.2 | 114.0 ± 131.2 | 149.0 ± 138.2 | 171.9 ± 142.1 | 128.1 ± 131.4 | 121.2 ± 130.8 | 159.1 ± 139.5 | 152.6 ± 132.5 | 152.3 ± 142.3 | 157.7 ± 142.4 | 141.5 ± 134.9 |
| ***Health behaviors and clinical characteristics*** |  |  |  |  |  |  |  |  |  |  |  |  |  |
| Current smoking |  |  |  |  |  |  |  |  |  |  |  |  |  |
| Yes | 138 (6.6) | 11 (7.8) | 127 (6.5) | 4 (5.4) | 134 (6.6) | 56 (5.9) | 82 (7.1) | 45 (7.2) | 93 (6.3) | 46 (5.2) | 83 (7.4) | 49 (6.0) | 89 (6.9) |
| No | 1,799 (85.4) | 120 (85.1) | 1,674 (85.4) | 65 (87.8) | 1,734 (85.3) | 808 (85.6) | 990 (85.3) | 521 (83.9) | 1,278 (86.1) | 764 (85.8) | 951 (85.1) | 692 (84.5) | 1,107 (86.0) |
| Missing | 169 (8.0) | 10 (7.1) | 159 (8.1) | 5 (6.8) | 164 (8.1) | 80 (8.5) | 89 (7.7) | 55 (8.9) | 114 (7.7) | 80 (9.0) | 83 (7.4) | 78 (9.5) | 91 (7.1) |
| Current alcohol use |  |  |  |  |  |  |  |  |  |  |  |  |  |
| Yes | 1,301 (61.8) | 78 (55.3) | 1,220 (62.2) | 44 (59.5) | 1,257 (61.9) | 564 (59.7) | 736 (63.4) | 401 (64.6) | 900 (60.6) | 554 (62.2) | 683 (61.1) | 488 (59.6) | 813 (63.2) |
| No | 516 (24.5) | 43 (30.5) | 471 (24.0) | 20 (27.0) | 496 (24.4) | 250 (26.5) | 266 (22.9) | 132 (21.3) | 384 (25.9) | 208 (23.4) | 288 (25.8) | 209 (25.5) | 307 (23.9) |
| Missing | 289 (13.7) | 20 (14.2) | 269 (13.7) | 10 (13.5) | 279 (13.7) | 130 (13.8) | 159 (13.7) | 88 (14.2) | 201 (13.5) | 128 (14.4) | 146 (13.1) | 122 (14.9) | 167 (13.0) |
| Body Mass Index (BMI, kg/m<sup>2</sup>) |  |  |  |  |  |  |  |  |  |  |  |  |  |
| Underweight (<18.5 kg/m<sup>2</sup>) | 39 (1.9) | 4 (2.8) | 35 (1.8) | 2 (2.7) | 37 (1.8) | 18 (1.9) | 21 (1.8) | 12 (1.9) | 27 (1.8) | 12 (1.3) | 26 (2.3) | 15 (1.8) | 24 (1.9) |
| Recommended weight (18.5 - < 25 kg/m<sup>2</sup>) | 777 (36.9) | 52 (36.9) | 725 (37.0) | 36 (48.6) | 741 (36.5) | 344 (36.4) | 433 (37.3) | 248 (39.9) | 529 (35.6) | 313 (35.2) | 425 (38.0) | 296 (36.1) | 481 (37.4) |
| Overweight (25 - < 30 kg/m<sup>2</sup>) | 527 (25.0) | 37 (26.2) | 488 (24.9) | 19 (25.7) | 508 (25.0) | 223 (23.6) | 303 (26.1) | 167 (26.9) | 360 (24.2) | 222 (24.9) | 278 (24.9) | 204 (24.9) | 323 (25.1) |
| Obesity (≥ 30 kg/m<sup>2</sup>) | 590 (28.0) | 38 (27.0) | 549 (28.0) | 11 (14.9) | 579 (28.5) | 274 (29.0) | 316 (27.2) | 141 (22.7) | 449 (30.2) | 260 (29.2) | 304 (27.2) | 223 (27.2) | 367 (28.5) |
| Missing | 173 (8.2) | 10 (7.1) | 163 (8.3) | 6 (8.1) | 167 (8.2) | 85 (9.0) | 88 (7.6) | 53 (8.5) | 120 (8.1) | 83 (9.3) | 84 (7.5) | 81 (9.9) | 92 (7.1) |
| Sleep medication use |  |  |  |  |  |  |  |  |  |  |  |  |  |
| Yes | 277 (13.2) | 10 (7.1) | 266 (13.6) | 4 (5.4) | 273 (13.4) | 134 (14.2) | 143 (12.3) | 91 (14.7) | 186 (12.5) | 142 (16.0) | 128 (11.5) | 119 (14.5) | 158 (12.3) |
| No | 1,800 (85.5) | 128 (90.8) | 1,670 (85.2) | 68 (91.9) | 1,732 (85.2) | 798 (84.5) | 1,002 (86.3) | 524 (84.4) | 1,276 (85.9) | 737 (82.8) | 972 (87.0) | 689 (84.1) | 1,111 (86.3) |
| Missing | 29 (1.4) | 3 (2.1) | 24 (1.2) | 2 (2.7) | 27 (1.3) | 12 (1.3) | 16 (1.4) | 6 (1.0) | 23 (1.5) | 11 (1.2) | 17 (1.5) | 11 (1.3) | 18 (1.4) |
| Physical activity<sup>9</sup> |  |  |  |  |  |  |  |  |  |  |  |  |  |
| Met physical activity guidelines | 284 (13.5) | 22 (15.6) | 262 (13.4) | 19 (25.7) | 265 (13.0) | 121 (12.8) | 163 (14.0) | 85 (13.7) | 199 (13.4) | 108 (12.1) | 157 (14.1) | 105 (12.8) | 179 (13.9) |
| Some physical activity | 1,654 (78.5) | 104 (73.8) | 1,547 (78.9) | 52 (70.3) | 1,602 (78.8) | 760 (80.5) | 894 (77.0) | 499 (80.4) | 1,155 (77.8) | 719 (80.8) | 863 (77.3) | 663 (81.0) | 991 (77.0) |
| No physical activity | 156 (7.4) | 11 (7.8) | 145 (7.4) | 2 (2.7) | 154 (7.6) | 56 (5.9) | 100 (8.6) | 33 (5.3) | 123 (8.3) | 61 (6.9) | 87 (7.8) | 46 (5.6) | 110 (8.5) |
| Missing | 12 (0.6) | 4 (2.8) | 6 (0.3) | 1 (1.4) | 11 (0.5) | 7 (0.7) | 4 (0.3) | 4 (0.6) | 8 (0.5) | 2 (0.2) | 10 (0.9) | 5 (0.6) | 7 (0.5) |
| ***Sleep health dimensions*** |  |  |  |  |  |  |  |  |  |  |  |  |  |
| Sleep duration |  |  |  |  |  |  |  |  |  |  |  |  |  |
| Short (< 7 hrs) | 756 (35.9) | 43 (30.5) | 712 (36.3) | 20 (27.0) | 736 (36.2) | 347 (36.8) | 409 (35.2) | 219 (35.3) | 537 (36.2) | 352 (39.6) | 371 (33.2) | 306 (37.4) | 450 (35.0) |
| Recommended (≥7 hrs) | 1,340 (63.6) | 98 (69.5) | 1,240 (63.3) | 53 (71.6) | 1,287 (63.3) | 592 (62.7) | 748 (64.4) | 400 (64.4) | 940 (63.3) | 536 (60.2) | 738 (66.1) | 511 (62.4) | 829 (64.4) |
| Missing | 10 (0.5) | 0 (0.0) | 8 (0.4) | 1 (1.4) | 9 (0.4) | 5 (0.5) | 4 (0.3) | 2 (0.3) | 8 (0.5) | 2 (0.2) | 8 (0.7) | 2 (0.2) | 8 (0.6) |
| Long sleep onset latency |  |  |  |  |  |  |  |  |  |  |  |  |  |
| Yes | 684 (32.5) | 47 (33.3) | 635 (32.4) | 21 (28.4) | 663 (32.6) | 312 (33.1) | 372 (32.0) | 215 (34.6) | 469 (31.6) | 303 (34.0) | 342 (30.6) | 286 (34.9) | 398 (30.9) |
| No | 1,413 (67.1) | 94 (66.7) | 1,318 (67.2) | 52 (70.3) | 1,361 (67.0) | 627 (66.4) | 786 (67.7) | 405 (65.2) | 1,008 (67.9) | 585 (65.7) | 768 (68.8) | 531 (64.8) | 882 (68.5) |
| Missing | 9 (0.4) | 0 (0.0) | 7 (0.4) | 1 (1.4) | 8 (0.4) | 5 (0.5) | 3 (0.3) | 1 (0.2) | 8 (0.5) | 2 (0.2) | 7 (0.6) | 2 (0.2) | 7 (0.5) |
| Sleep maintenance difficulty |  |  |  |  |  |  |  |  |  |  |  |  |  |
| Yes | 734 (34.9) | 43 (30.5) | 690 (35.2) | 27 (36.5) | 707 (34.8) | 347 (36.8) | 387 (33.3) | 228 (36.7) | 506 (34.1) | 312 (35.1) | 389 (34.8) | 297 (36.3) | 437 (34.0) |
| No | 1,345 (63.9) | 96 (68.1) | 1,247 (63.6) | 44 (59.5) | 1,301 (64.0) | 583 (61.8) | 762 (65.6) | 390 (62.8) | 955 (64.3) | 569 (63.9) | 711 (63.7) | 513 (62.6) | 832 (64.6) |
| Missing | 27 (1.3) | 2 (1.4) | 23 (1.2) | 3 (4.1) | 24 (1.2) | 14 (1.5) | 12 (1.0) | 3 (0.5) | 24 (1.6) | 9 (1.0) | 17 (1.5) | 9 (1.1) | 18 (1.4) |
| Daytime dysfunction |  |  |  |  |  |  |  |  |  |  |  |  |  |
| Yes | 40 (1.9) | 1 (0.7) | 39 (2.0) | 2 (2.7) | 38 (1.9) | 23 (2.4) | 17 (1.5) | 14 (2.3) | 26 (1.8) | 14 (1.6) | 24 (2.1) | 16 (2.0) | 24 (1.9) |
| No | 2,036 (96.7) | 137 (97.2) | 1,897 (96.8) | 71 (95.9) | 1,965 (96.7) | 904 (95.8) | 1,132 (97.5) | 601 (96.8) | 1,435 (96.6) | 867 (97.4) | 1,073 (96.1) | 795 (97.1) | 1,241 (96.4) |
| Missing | 30 (1.4) | 3 (2.1) | 24 (1.2) | 1 (1.4) | 29 (1.4) | 17 (1.8) | 12 (1.0) | 6 (1.0) | 24 (1.6) | 9 (1.0) | 20 (1.8) | 8 (1.0) | 22 (1.7) |
| Diagnosed insomnia |  |  |  |  |  |  |  |  |  |  |  |  |  |
| Yes | 65 (3.1) | 4 (2.8) | 61 (3.1) | 0 (0.0) | 65 (3.2) | 33 (3.5) | 32 (2.8) | 19 (3.1) | 46 (3.1) | 32 (3.6) | 31 (2.8) | 27 (3.3) | 38 (3.0) |
| No | 2,030 (96.4) | 137 (97.2) | 1,890 (96.4) | 73 (98.6) | 1,957 (96.3) | 905 (95.9) | 1,125 (96.9) | 601 (96.8) | 1,429 (96.2) | 854 (96.0) | 1,079 (96.6) | 789 (96.3) | 1,241 (96.4) |
| Missing | 11 (0.5) | 0 (0.0) | 9 (0.5) | 1 (1.4) | 10 (0.5) | 6 (0.6) | 4 (0.3) | 1 (0.2) | 10 (0.7) | 4 (0.4) | 7 (0.6) | 3 (0.4) | 8 (0.6) |
| Diagnosed sleep apnea |  |  |  |  |  |  |  |  |  |  |  |  |  |
| Yes | 182 (8.6) | 13 (9.2) | 169 (8.6) | 4 (5.4) | 178 (8.8) | 88 (9.3) | 94 (8.1) | 36 (5.8) | 146 (9.8) | 96 (10.8) | 82 (7.3) | 73 (8.9) | 109 (8.5) |
| No | 1,913 (90.8) | 128 (90.8) | 1,782 (90.9) | 69 (93.2) | 1,844 (90.7) | 850 (90.0) | 1,063 (91.6) | 584 (94.0) | 1,329 (89.5) | 790 (88.8) | 1,028 (92.0) | 743 (90.7) | 1,170 (90.9) |
| Missing | 11 (0.5) | 0 (0.0) | 9 (0.5) | 1 (1.4) | 10 (0.5) | 6 (0.6) | 4 (0.3) | 1 (0.2) | 10 (0.7) | 4 (0.4) | 7 (0.6) | 3 (0.4) | 8 (0.6) |
| Cumulative poor sleep score<sup>10</sup> |  |  |  |  |  |  |  |  |  |  |  |  |  |
| High | 280 (13.3) | 18 (12.8) | 261 (13.3) | 6 (8.1) | 274 (13.5) | 133 (14.1) | 147 (12.7) | 84 (13.5) | 196 (13.2) | 135 (15.2) | 135 (12.1) | 116 (14.2) | 164 (12.7) |
| Low | 1,818 (86.3) | 123 (87.2) | 1,693 (86.4) | 67 (90.5) | 1,751 (86.2) | 806 (85.4) | 1,012 (87.2) | 536 (86.3) | 1,282 (86.3) | 753 (84.6) | 976 (87.4) | 701 (85.6) | 1,117 (86.8) |
| Missing | 8 (0.4) | 0 (0.0) | 6 (0.3) | 1 (1.4) | 7 (0.3) | 5 (0.5) | 2 (0.2) | 1 (0.2) | 7 (0.5) | 2 (0.2) | 6 (0.5) | 2 (0.2) | 6 (0.5) |
| Latent class of multidimensional sleep<sup>11,12</sup> |  |  |  |  |  |  |  |  |  |  |  |  |  |
| Favorable sleep | 1,600 (76.0) | 111 (77.9) | 1,488 (75.9) | 63 (86.3) | 1,537 (75.6) | 704 (74.7) | 896 (77.1) | 462 (74.3) | 1,138 (76.7) | 665 (74.8) | 865 (77.4) | 610 (74.5) | 990 (77.0) |
| Poor sleep | 505 (24.0) | 32 (22.1) | 472 (24.1) | 10 (13.7) | 495 (24.4) | 239 (25.3) | 266 (22.9) | 160 (25.7) | 345 (23.3) | 224 (25.2) | 252 (22.6) | 209 (25.5) | 296 (23.0) |

Data are presented as mean ± standard deviation or n (%).
<sup>1</sup>Missing sex: n = 10
<sup>2</sup>Absence of a central heating system was assessed by asking participants, 'Does your current residence have a central heating system with ducts that blow air into most rooms?'. Participants responded 'yes' or 'no'.
<sup>3</sup>Absence of a cooling system was assessed by asking participants, 'Do you use air conditioning to cool your current residence?'. Participants responded 'yes' or 'no'.
<sup>4</sup>Moisture, mildew, or mold was assessed by asking participants four questions regarding dampness, mildew odor or musty smell, renovations/repairs due to moisture damage, and presence of mold: '(1) During the past 12 months, has there been water or dampness in your residence from broken pipes, leaks, heavy rain, or floods', dichotomized as 'yes' or 'no'; (2) 'How many weeks in the last 52 weeks (1 year) has your residence had a mildew odor or musty smell', dichotomized as 'yes' for ≥1 week and 'no' for 0 weeks; (3) 'During the time you have lived there, have there been renovations or repairs (due to moisture damage) in your residence?', dichotomized as 'yes' or 'no'; and (4) 'How many weeks in the last 52 weeks (1 year) have you noticed mold in our residence dichotomized as 'yes' for ≥ 1 week and 'no' for 0 weeks. The responses to the prior four questions to capture moisture, mildew, or mold were combined and dichotomized as ‘yes’ if participants responded ‘yes’ or ‘1 or more weeks’ to any of the questions versus ‘no’ if participants responded ‘no’ or ‘0 weeks’ to all the questions. Further, if participants left ≤3 responses blank but reported ‘no’ to at least one question about moisture, mildew, or mold (~4% of observations), response was categorized as ‘no’. If participants did not respond to any of the four questions, moisture, mildew, or mold was coded as missing.
<sup>5</sup>Renovations/repairs for anything other than moisture was assessed by asking participants, 'Other than for moisture damage, has there been painting, wall-papering, or floor refinishing in your current residence during the past 12 months?'. Participants responded 'yes' or 'no'.
<sup>6</sup>Pests was assessed by asking participants, 'During the time you have been living in your current residence, has your residence ever been treated regularly with insecticides or pesticides, either by you or someone else?'. Participants responded 'yes' or 'no'.
<sup>7</sup>Adverse housing conditions is a cumulative measure of all adverse physical housing conditions. This was defined as 'High' if participants reported ≥ 2 housing exposures and 'Low' if participants reported < 2 housing exposures.
<sup>8</sup>Missing housing conditions among Men: ‘Heating’ (n = 4); ‘Moisture, mildew, or mold’ (n = 1); ‘Pests’ (n = 33)
<sup>9</sup>Individuals reported physical activity responding to three questions: (1) 'Times per week on average spent exercising more than 15 minutes - mild exercise', (2) 'Times per week on average spent exercising more than 15 minutes - moderate exercise', and (3) 'Times per week on average spent exercising more than 15 minutes - strenuous exercise'. Physical activity was defined as 'Met physical activity requirements' if participants reported any combination of having 75 minutes of strenuous exercise or 150 minutes of moderate exercise, 'Some physical activity' if participants reported any amount of exercise less than 75 minutes of strenuous exercise or 150 minutes of moderate exercise, and 'No physical activity if participants reported 0 times per week for mild, moderate, and strenuous exercise.
<sup>10</sup>Cumulative poor sleep score was derived by allotting one point per sleep dimension. High poor sleep score was defined as having a score of ≥ 3 sleep health dimensions. Low poor sleep score was defined as having a score of < 3 sleep health dimensions.
<sup>11</sup>The sum counts may not match the total N because pooled estimates are based on averaged class proportions across imputations. Pooled results reflect averaged proportions rather than raw counts.
<sup>12</sup>Multiple imputation was applied only to the covariates in the latent class model. Since latent class indicators were not imputed, individuals missing all latent class indicators could not be assigned a posterior class probability and as such, were excluded from the latent class frequency counts.
<sup>13</sup>Missing housing conditions among Women: ‘Heating’ (n = 5); ‘Moisture, mildew, or mold’ (n = 1); ‘Pests’ (n = 99)

**Supplemental Table 6.** Sociodemographic characteristics, health behaviors, clinical characteristics, residential characteristics, and sleep health dimensions of PEGS participants (n = 3,070) by housing conditions and race and ethnicity^1^.

| **Characteristic** | **Total** | **Heating<sup>2</sup>** |  | **Cooling<sup>3</sup>** |  | **Moisture, mildew, or mold<sup>4</sup>** |  | **Renovations/repairs for anything other than moisture<sup>5</sup>** |  | **Pests<sup>6</sup>** |  | **Adverse housing conditions<sup>7</sup>** |  |
|---|---|---|---|---|---|---|---|---|---|---|---|---|---|
| **Hispanic or Latino<sup>8</sup>** |  |  |  |  |  |  |  |  |  |  |  |  |  |
|  |  | **No** | **Yes** | **No** | **Yes** | **Yes** | **No** | **Yes** | **No** | **Yes** | **No** | **High** | **Low** |
| Total | 93 (3.0) | 8 (8.7) | 84 (91.3) | 4 (4.3) | 89 (95.7) | 28 (30.1) | 65 (69.9) | 30 (32.3) | 63 (67.7) | 43 (50.0) | 43 (50.0) | 31 (33.3) | 62 (66.7) |
| ***Sociodemographic characteristics*** |  |  |  |  |  |  |  |  |  |  |  |  |  |
| Age (years) | 45.7 ± 11.2 | 37.6 ± 11.5 | 46.6 ± 10.9 | 36.2 ± 12.7 | 46.2 ± 11.0 | 45.0 ± 11.9 | 46.1 ± 10.9 | 47.1 ± 11.4 | 45.1 ± 11.1 | 48.6 ± 10.5 | 44.4 ± 11.6 | 45.6 ± 12.3 | 45.8 ± 10.7 |
| Sex |  |  |  |  |  |  |  |  |  |  |  |  |  |
| Men | 32 (34.4) | 4 (50.0) | 28 (33.3) | 3 (75.0) | 29 (32.6) | 9 (32.1) | 23 (35.4) | 12 (40.0) | 20 (31.7) | 17 (39.5) | 12 (27.9) | 12 (38.7) | 20 (32.3) |
| Women | 61 (65.6) | 4 (50.0) | 56 (66.7) | 1 (25.0) | 60 (67.4) | 19 (67.9) | 42 (64.6) | 18 (60.0) | 43 (68.3) | 26 (60.5) | 31 (72.1) | 19 (61.3) | 42 (67.7) |
| Missing | 0 (0.0) | 0 (0.0) | 0 (0.0) | 0 (0.0) | 0 (0.0) | 0 (0.0) | 0 (0.0) | 0 (0.0) | 0 (0.0) | 0 (0.0) | 0 (0.0) | 0 (0.0) | 0 (0.0) |
| Educational attainment |  |  |  |  |  |  |  |  |  |  |  |  |  |
| ≤ High School/GED | 1 (1.1) | 0 (0.0) | 1 (1.2) | 0 (0.0) | 1 (1.1) | 0 (0.0) | 1 (1.5) | 0 (0.0) | 1 (1.6) | 1 (2.3) | 0 (0.0) | 0 (0.0) | 1 (1.6) |
| Some college/technical or vocational degree | 22 (23.7) | 3 (37.5) | 18 (21.4) | 2 (50.0) | 20 (22.5) | 4 (14.3) | 18 (27.7) | 9 (30.0) | 13 (20.6) | 12 (27.9) | 9 (20.9) | 8 (25.8) | 14 (22.6) |
| ≥ Bachelor’s degree | 58 (62.4) | 4 (50.0) | 54 (64.3) | 1 (25.0) | 57 (64.0) | 20 (71.4) | 38 (58.5) | 18 (60.0) | 40 (63.5) | 26 (60.5) | 27 (62.8) | 19 (61.3) | 39 (62.9) |
| Missing | 12 (12.9) | 1 (12.5) | 11 (13.1) | 1 (25.0) | 11 (12.4) | 4 (14.3) | 8 (12.3) | 3 (10.0) | 9 (14.3) | 4 (9.3) | 7 (16.3) | 4 (12.9) | 8 (12.9) |
| Annual household income |  |  |  |  |  |  |  |  |  |  |  |  |  |
| <\$20,000 - \$49,999 | 29 (31.2) | 6 (75.0) | 22 (26.2) | 3 (75.0) | 26 (29.2) | 7 (25.0) | 22 (33.8) | 8 (26.7) | 21 (33.3) | 12 (27.9) | 13 (30.2) | 10 (32.3) | 19 (30.6) |
| \$50,0000 - \$79,999 | 26 (28.0) | 0 (0.0) | 26 (31.0) | 0 (0.0) | 26 (29.2) | 9 (32.1) | 17 (26.2) | 8 (26.7) | 18 (28.6) | 12 (27.9) | 12 (27.9) | 6 (19.4) | 20 (32.3) |
| ≥ \$80,000 | 27 (29.0) | 1 (12.5) | 26 (31.0) | 0 (0.0) | 27 (30.3) | 8 (28.6) | 19 (29.2) | 11 (36.7) | 16 (25.4) | 16 (37.2) | 11 (25.6) | 11 (35.5) | 16 (25.8) |
| Missing | 11 (11.8) | 1 (12.5) | 10 (11.9) | 1 (25.0) | 10 (11.2) | 4 (14.3) | 7 (10.8) | 3 (10.0) | 8 (12.7) | 3 (7.0) | 7 (16.3) | 4 (12.9) | 7 (11.3) |
| ***Residential characteristics*** |  |  |  |  |  |  |  |  |  |  |  |  |  |
| Type of current residence |  |  |  |  |  |  |  |  |  |  |  |  |  |
| Detached house | 64 (68.8) | 1 (12.5) | 63 (75.0) | 1 (25.0) | 63 (70.8) | 17 (60.7) | 47 (72.3) | 21 (70.0) | 43 (68.3) | 31 (72.1) | 32 (74.4) | 17 (54.8) | 47 (75.8) |
| Duplex/triplex or Row house/town house | 13 (14.0) | 3 (37.5) | 10 (11.9) | 2 (50.0) | 11 (12.4) | 4 (14.3) | 9 (13.8) | 3 (10.0) | 10 (15.9) | 5 (11.6) | 7 (16.3) | 5 (16.1) | 8 (12.9) |
| Apartment | 12 (12.9) | 4 (50.0) | 8 (9.5) | 1 (25.0) | 11 (12.4) | 6 (21.4) | 6 (9.2) | 4 (13.3) | 8 (12.7) | 6 (14.0) | 1 (2.3) | 8 (25.8) | 4 (6.5) |
| Mobile home / trailer | 2 (2.2) | 0 (0.0) | 2 (2.4) | 0 (0.0) | 2 (2.2) | 0 (0.0) | 2 (3.1) | 2 (6.7) | 0 (0.0) | 1 (2.3) | 1 (2.3) | 1 (3.2) | 1 (1.6) |
| Other type of residence | 0 (0.0) | 0 (0.0) | 0 (0.0) | 0 (0.0) | 0 (0.0) | 0 (0.0) | 0 (0.0) | 0 (0.0) | 0 (0.0) | 0 (0.0) | 0 (0.0) | 0 (0.0) | 0 (0.0) |
| Missing | 2 (2.2) | 0 (0.0) | 1 (1.2) | 0 (0.0) | 2 (2.2) | 1 (3.6) | 1 (1.5) | 0 (0.0) | 2 (3.2) | 0 (0.0) | 2 (4.7) | 0 (0.0) | 2 (3.2) |
| Urbanicity/Rurality of current residence |  |  |  |  |  |  |  |  |  |  |  |  |  |
| Urban | 33 (35.5) | 6 (75.0) | 27 (32.1) | 2 (50.0) | 31 (34.8) | 7 (25.0) | 26 (40.0) | 9 (30.0) | 24 (38.1) | 15 (34.9) | 16 (37.2) | 8 (25.8) | 25 (40.3) |
| Suburban | 37 (39.8) | 1 (12.5) | 36 (42.9) | 1 (25.0) | 36 (40.4) | 12 (42.9) | 25 (38.5) | 10 (33.3) | 27 (42.9) | 15 (34.9) | 19 (44.2) | 12 (38.7) | 25 (40.3) |
| Small town | 12 (12.9) | 1 (12.5) | 11 (13.1) | 1 (25.0) | 11 (12.4) | 4 (14.3) | 8 (12.3) | 6 (20.0) | 6 (9.5) | 8 (18.6) | 4 (9.3) | 6 (19.4) | 6 (9.7) |
| Rural | 9 (9.7) | 0 (0.0) | 9 (10.7) | 1 (25.0) | 9 (10.1) | 4 (14.3) | 5 (7.7) | 5 (16.7) | 4 (6.3) | 5 (11.6) | 2 (4.7) | 5 (16.1) | 4 (6.5) |
| Other residence location | 1 (1.1) | 0 (0.0) | 1 (1.2) | 0 (0.0) | 1 (1.1) | 0 (0.0) | 1 (1.5) | 0 (0.0) | 1 (1.6) | 0 (0.0) | 1 (2.3) | 0 (0.0) | 1 (1.6) |
| Missing | 1 (1.1) | 0 (0.0) | 0 (0.0) | 0 (0.0) | 1 (1.1) | 1 (3.6) | 0 (0.0) | 0 (0.0) | 1 (1.6) | 0 (0.0) | 1 (2.3) | 0 (0.0) | 1 (1.6) |
| Duration of residency (months) | 98.6 ± 90.6 | 24.5 ± 22.4 | 105.9 ± 91.5 | 29.0 ± 16.8 | 101.9 ± 91.3 | 99.2 ± 82.1 | 98.4 ± 94.4 | 91.0 ± 101.0 | 102.3 ± 85.8 | 117.1 ± 93.8 | 91.5 ± 86.7 | 90.7 ± 97.8 | 102.6 ± 87.3 |
| ***Health behaviors and clinical characteristics*** |  |  |  |  |  |  |  |  |  |  |  |  |  |
| Current smoking |  |  |  |  |  |  |  |  |  |  |  |  |  |
| Yes | 2 (2.2) | 0 (0.0) | 2 (2.4) | 0 (0.0) | 2 (2.2) | 0 (0.0) | 2 (3.1) | 0 (0.0) | 2 (3.2) | 2 (4.7) | 0 (0.0) | 0 (0.0) | 2 (3.2) |
| No | 79 (84.9) | 7 (87.5) | 71 (84.5) | 3 (75.0) | 76 (85.4) | 24 (85.7) | 55 (84.6) | 25 (83.3) | 54 (85.7) | 36 (83.7) | 37 (86.0) | 25 (80.6) | 54 (87.1) |
| Missing | 12 (12.9) | 1 (12.5) | 11 (13.1) | 1 (25.0) | 11 (12.4) | 4 (14.3) | 8 (12.3) | 5 (16.7) | 7 (11.1) | 5 (11.6) | 6 (14.0) | 6 (19.4) | 6 (9.7) |
| Current alcohol use |  |  |  |  |  |  |  |  |  |  |  |  |  |
| Yes | 61 (65.6) | 6 (75.0) | 54 (64.3) | 3 (75.0) | 58 (65.2) | 19 (67.9) | 42 (64.6) | 19 (63.3) | 42 (66.7) | 29 (67.4) | 28 (65.1) | 18 (58.1) | 43 (69.4) |
| No | 18 (19.4) | 1 (12.5) | 17 (20.2) | 0 (0.0) | 18 (20.2) | 5 (17.9) | 13 (20.0) | 7 (23.3) | 11 (17.5) | 9 (20.9) | 7 (16.3) | 8 (25.8) | 10 (16.1) |
| Missing | 14 (15.1) | 1 (12.5) | 13 (15.5) | 1 (25.0) | 13 (14.6) | 4 (14.3) | 10 (15.4) | 4 (13.3) | 10 (15.9) | 5 (11.6) | 8 (18.6) | 5 (16.1) | 9 (14.5) |
| Body Mass Index (BMI, kg/m<sup>2</sup>) |  |  |  |  |  |  |  |  |  |  |  |  |  |
| Underweight (<18.5 kg/m<sup>2</sup>) | 1 (1.1) | 0 (0.0) | 1 (1.2) | 0 (0.0) | 1 (1.1) | 0 (0.0) | 1 (1.5) | 0 (0.0) | 1 (1.6) | 1 (2.3) | 0 (0.0) | 0 (0.0) | 1 (1.6) |
| Recommended weight (18.5 - < 25 kg/m<sup>2</sup>) | 31 (33.3) | 1 (12.5) | 30 (35.7) | 1 (25.0) | 30 (33.7) | 8 (28.6) | 23 (35.4) | 10 (33.3) | 21 (33.3) | 17 (39.5) | 13 (30.2) | 11 (35.5) | 20 (32.3) |
| Overweight (25 - < 30 kg/m<sup>2</sup>) | 33 (35.5) | 5 (62.5) | 28 (33.3) | 1 (25.0) | 32 (36.0) | 8 (28.6) | 25 (38.5) | 12 (40.0) | 21 (33.3) | 13 (30.2) | 15 (34.9) | 11 (35.5) | 22 (35.5) |
| Obesity (≥ 30 kg/m<sup>2</sup>) | 17 (18.3) | 1 (12.5) | 15 (17.9) | 1 (25.0) | 16 (18.0) | 8 (28.6) | 9 (13.8) | 5 (16.7) | 12 (19.0) | 9 (20.9) | 8 (18.6) | 5 (16.1) | 12 (19.4) |
| Missing | 11 (11.8) | 1 (12.5) | 10 (11.9) | 1 (25.0) | 10 (11.2) | 4 (14.3) | 7 (10.8) | 3 (10.0) | 8 (12.7) | 3 (7.0) | 7 (16.3) | 4 (12.9) | 7 (11.3) |
| Sleep medication use |  |  |  |  |  |  |  |  |  |  |  |  |  |
| Yes | 4 (4.3) | 0 (0.0) | 4 (4.8) | 0 (0.0) | 4 (4.5) | 0 (0.0) | 4 (6.2) | 3 (10.0) | 1 (1.6) | 1 (2.3) | 3 (7.0) | 1 (3.2) | 3 (4.8) |
| No | 85 (91.4) | 8 (100.0) | 77 (91.7) | 4 (100.0) | 81 (91.0) | 26 (92.9) | 59 (90.8) | 25 (83.3) | 60 (95.2) | 40 (93.0) | 38 (88.4) | 28 (90.3) | 57 (91.9) |
| Missing | 4 (4.3) | 0 (0.0) | 3 (3.6) | 0 (0.0) | 4 (4.5) | 2 (7.1) | 2 (3.1) | 2 (6.7) | 2 (3.2) | 2 (4.7) | 2 (4.7) | 2 (6.5) | 2 (3.2) |
| Physical activity<sup>9</sup> |  |  |  |  |  |  |  |  |  |  |  |  |  |
| Met physical activity guidelines | 16 (17.2) | 0 (0.0) | 16 (19.0) | 0 (0.0) | 16 (18.0) | 8 (28.6) | 8 (12.3) | 7 (23.3) | 9 (14.3) | 5 (11.6) | 10 (23.3) | 5 (16.1) | 11 (17.7) |
| Some physical activity | 69 (74.2) | 7 (87.5) | 62 (73.8) | 4 (100.0) | 65 (73.0) | 17 (60.7) | 52 (80.0) | 22 (73.3) | 47 (74.6) | 34 (79.1) | 29 (67.4) | 24 (77.4) | 45 (72.6) |
| No physical activity | 7 (7.5) | 1 (12.5) | 6 (7.1) | 0 (0.0) | 7 (7.9) | 2 (7.1) | 5 (7.7) | 1 (3.3) | 6 (9.5) | 4 (9.3) | 3 (7.0) | 2 (6.5) | 5 (8.1) |
| Missing | 1 (1.1) | 0 (0.0) | 0 (0.0) | 0 (0.0) | 1 (1.1) | 1 (3.6) | 0 (0.0) | 0 (0.0) | 1 (1.6) | 0 (0.0) | 1 (2.3) | 0 (0.0) | 1 (1.6) |
| ***Sleep health dimensions*** |  |  |  |  |  |  |  |  |  |  |  |  |  |
| Sleep duration |  |  |  |  |  |  |  |  |  |  |  |  |  |
| Short (< 7 hrs) | 38 (40.9) | 6 (75.0) | 32 (38.1) | 3 (75.0) | 35 (39.3) | 14 (50.0) | 24 (36.9) | 12 (40.0) | 26 (41.3) | 14 (32.6) | 19 (44.2) | 16 (51.6) | 22 (35.5) |
| Recommended (≥7 hrs) | 52 (55.9) | 2 (25.0) | 50 (59.5) | 1 (25.0) | 51 (57.3) | 12 (42.9) | 40 (61.5) | 17 (56.7) | 35 (55.6) | 28 (65.1) | 22 (51.2) | 14 (45.2) | 38 (61.3) |
| Missing | 3 (3.2) | 0 (0.0) | 2 (2.4) | 0 (0.0) | 3 (3.4) | 2 (7.1) | 1 (1.5) | 1 (3.3) | 2 (3.2) | 1 (2.3) | 2 (4.7) | 1 (3.2) | 2 (3.2) |
| Long sleep onset latency |  |  |  |  |  |  |  |  |  |  |  |  |  |
| Yes | 26 (28.0) | 3 (37.5) | 23 (27.4) | 2 (50.0) | 24 (27.0) | 11 (39.3) | 15 (23.1) | 8 (26.7) | 18 (28.6) | 9 (20.9) | 17 (39.5) | 9 (29.0) | 17 (27.4) |
| No | 64 (68.8) | 5 (62.5) | 59 (70.2) | 2 (50.0) | 62 (69.7) | 15 (53.6) | 49 (75.4) | 21 (70.0) | 43 (68.3) | 33 (76.7) | 24 (55.8) | 21 (67.7) | 43 (69.4) |
| Missing | 3 (3.2) | 0 (0.0) | 2 (2.4) | 0 (0.0) | 3 (3.4) | 2 (7.1) | 1 (1.5) | 1 (3.3) | 2 (3.2) | 1 (2.3) | 2 (4.7) | 1 (3.2) | 2 (3.2) |
| Sleep maintenance difficulty |  |  |  |  |  |  |  |  |  |  |  |  |  |
| Yes | 25 (26.9) | 2 (25.0) | 23 (27.4) | 2 (50.0) | 23 (25.8) | 5 (17.9) | 20 (30.8) | 5 (16.7) | 20 (31.7) | 11 (25.6) | 14 (32.6) | 5 (16.1) | 20 (32.3) |
| No | 66 (71.0) | 6 (75.0) | 60 (71.4) | 2 (50.0) | 64 (71.9) | 21 (75.0) | 45 (69.2) | 24 (80.0) | 42 (66.7) | 31 (72.1) | 28 (65.1) | 25 (80.6) | 41 (66.1) |
| Missing | 2 (2.2) | 0 (0.0) | 1 (1.2) | 0 (0.0) | 2 (2.2) | 2 (7.1) | 0 (0.0) | 1 (3.3) | 1 (1.6) | 1 (2.3) | 1 (2.3) | 1 (3.2) | 1 (1.6) |
| Daytime dysfunction |  |  |  |  |  |  |  |  |  |  |  |  |  |
| Yes | 1 (1.1) | 0 (0.0) | 1 (1.2) | 0 (0.0) | 1 (1.1) | 1 (3.6) | 0 (0.0) | 0 (0.0) | 1 (1.6) | 1 (2.3) | 0 (0.0) | 1 (3.2) | 0 (0.0) |
| No | 88 (94.6) | 8 (100.0) | 80 (95.2) | 4 (100.0) | 84 (94.4) | 25 (89.3) | 63 (96.9) | 29 (96.7) | 59 (93.7) | 40 (93.0) | 41 (95.3) | 29 (93.5) | 59 (95.2) |
| Missing | 4 (4.3) | 0 (0.0) | 3 (3.6) | 0 (0.0) | 4 (4.5) | 2 (7.1) | 2 (3.1) | 1 (3.3) | 3 (4.8) | 2 (4.7) | 2 (4.7) | 1 (3.2) | 3 (4.8) |
| Diagnosed insomnia |  |  |  |  |  |  |  |  |  |  |  |  |  |
| Yes | 2 (2.2) | 0 (0.0) | 2 (2.4) | 0 (0.0) | 2 (2.2) | 0 (0.0) | 2 (3.1) | 1 (3.3) | 1 (1.6) | 1 (2.3) | 1 (2.3) | 0 (0.0) | 2 (3.2) |
| No | 89 (95.7) | 8 (100.0) | 81 (96.4) | 4 (100.0) | 85 (95.5) | 26 (92.9) | 63 (96.9) | 28 (93.3) | 61 (96.8) | 41 (95.3) | 41 (95.3) | 30 (96.8) | 59 (95.2) |
| Missing | 2 (2.2) | 0 (0.0) | 1 (1.2) | 0 (0.0) | 2 (2.2) | 2 (7.1) | 0 (0.0) | 1 (3.3) | 1 (1.6) | 1 (2.3) | 1 (2.3) | 1 (3.2) | 1 (1.6) |
| Diagnosed sleep apnea |  |  |  |  |  |  |  |  |  |  |  |  |  |
| Yes | 10 (10.8) | 0 (0.0) | 10 (11.9) | 0 (0.0) | 10 (11.2) | 3 (10.7) | 7 (10.8) | 5 (16.7) | 5 (7.9) | 5 (11.6) | 5 (11.6) | 4 (12.9) | 6 (9.7) |
| No | 81 (87.1) | 8 (100.0) | 73 (86.9) | 4 (100.0) | 77 (86.5) | 23 (82.1) | 58 (89.2) | 24 (80.0) | 57 (90.5) | 37 (86.0) | 37 (86.0) | 26 (83.9) | 55 (88.7) |
| Missing | 2 (2.2) | 0 (0.0) | 1 (1.2) | 0 (0.0) | 2 (2.2) | 2 (7.1) | 0 (0.0) | 1 (3.3) | 1 (1.6) | 1 (2.3) | 1 (2.3) | 1 (3.2) | 1 (1.6) |
| Cumulative poor sleep score<sup>10</sup> |  |  |  |  |  |  |  |  |  |  |  |  |  |
| High | 10 (10.8) | 1 (12.5) | 9 (10.7) | 0 (0.0) | 10 (11.2) | 4 (14.3) | 6 (9.2) | 3 (10.0) | 7 (11.1) | 3 (7.0) | 7 (16.3) | 3 (9.7) | 7 (11.3) |
| Low | 81 (87.1) | 7 (87.5) | 74 (88.1) | 4 (100.0) | 77 (86.5) | 22 (78.6) | 59 (90.8) | 26 (86.7) | 55 (87.3) | 39 (90.7) | 35 (81.4) | 27 (87.1) | 54 (87.1) |
| Missing | 2 (2.2) | 0 (0.0) | 1 (1.2) | 0 (0.0) | 2 (2.2) | 2 (7.1) | 0 (0.0) | 1 (3.3) | 1 (1.6) | 1 (2.3) | 1 (2.3) | 1 (3.2) | 1 (1.6) |
| Latent class of multidimensional sleep<sup>11,12</sup> |  |  |  |  |  |  |  |  |  |  |  |  |  |
| Favorable sleep | 70 (76.53) | 6 (75.0) | 64 (76.7) | 2 (50.0) | 68 (77.8) | 20 (75.4) | 50 (77.0) | 23 (79.4) | 47 (75.2) | 34 (81.0) | 29 (68.2) | 23 (76.7) | 47 (76.5) |
| Poor sleep | 21 (23.47) | 2 (25.0) | 19 (23.3) | 2 (50.0) | 19 (22.2) | 6 (24.6) | 15 (23.0) | 6 (20.6) | 15 (24.8) | 8 (19.0) | 13 (31.8) | 7 (23.3) | 14 (23.5) |
| **Non-Hispanic Black<sup>13</sup>** |  |  |  |  |  |  |  |  |  |  |  |  |  |
| **Characteristic** | **Total** | **Heating<sup>2</sup>** |  | **Cooling<sup>3</sup>** |  | **Moisture, mildew, or mold<sup>4</sup>** |  | **Renovations/repairs for anything other than moisture<sup>5</sup>** |  | **Pests<sup>6</sup>** |  | **Adverse housing conditions<sup>7</sup>** |  |
|  |  | **No** | **Yes** | **No** | **Yes** | **Yes** | **No** | **Yes** | **No** | **Yes** | **No** | **High** | **Low** |
| Total | 297 (9.7) | 15 (5.1) | 280 (94.9) | 6 (2.0) | 291 (98.0) | 120 (40.4) | 177 (59.6) | 65 (21.9) | 232 (78.1) | 132 (48.0) | 143 (52.0) | 105 (35.4) | 192 (64.6) |
| ***Sociodemographic characteristics*** |  |  |  |  |  |  |  |  |  |  |  |  |  |
| Age (years) | 50.2 ± 13.5 | 47.5 ± 15.9 | 50.4 ± 13.4 | 48.9 ± 20.2 | 50.3 ± 13.4 | 50.5 ± 12.9 | 50.1 ± 13.9 | 50.7 ± 12.0 | 50.1 ± 13.9 | 51.2 ± 12.9 | 50.9 ± 13.5 | 51.1 ± 13.1 | 49.7 ± 13.7 |
| Sex |  |  |  |  |  |  |  |  |  |  |  |  |  |
| Men | 75 (25.3) | 4 (26.7) | 70 (25.0) | 4 (66.7) | 71 (24.4) | 25 (20.8) | 50 (28.2) | 15 (23.1) | 60 (25.9) | 40 (30.3) | 29 (20.3) | 26 (24.8) | 49 (25.5) |
| Women | 222 (74.7) | 11 (73.3) | 210 (75.0) | 2 (33.3) | 220 (75.6) | 95 (79.2) | 127 (71.8) | 50 (76.9) | 172 (74.1) | 92 (69.7) | 114 (79.7) | 79 (75.2) | 143 (74.5) |
| Missing | 0 (0.0) | 0 (0.0) | 0 (0.0) | 0 (0.0) | 0 (0.0) | 0 (0.0) | 0 (0.0) | 0 (0.0) | 0 (0.0) | 0 (0.0) | 0 (0.0) | 0 (0.0) | 0 (0.0) |
| Educational attainment |  |  |  |  |  |  |  |  |  |  |  |  |  |
| ≤ High School/GED | 43 (14.5) | 2 (13.3) | 41 (14.6) | 2 (33.3) | 41 (14.1) | 8 (6.7) | 35 (19.8) | 6 (9.2) | 37 (15.9) | 13 (9.8) | 25 (17.5) | 9 (8.6) | 34 (17.7) |
| Some college/technical or vocational degree | 81 (27.3) | 10 (66.7) | 70 (25.0) | 1 (16.7) | 80 (27.5) | 37 (30.8) | 44 (24.9) | 19 (29.2) | 62 (26.7) | 37 (28.0) | 37 (25.9) | 31 (29.5) | 50 (26.0) |
| ≥ Bachelor’s degree | 142 (47.8) | 3 (20.0) | 139 (49.6) | 3 (50.0) | 139 (47.8) | 59 (49.2) | 83 (46.9) | 37 (56.9) | 105 (45.3) | 62 (47.0) | 72 (50.3) | 52 (49.5) | 90 (46.9) |
| Missing | 31 (10.4) | 0 (0.0) | 30 (10.7) | 0 (0.0) | 31 (10.7) | 16 (13.3) | 15 (8.5) | 3 (4.6) | 28 (12.1) | 20 (15.2) | 9 (6.3) | 13 (12.4) | 18 (9.4) |
| Annual household income |  |  |  |  |  |  |  |  |  |  |  |  |  |
| <\$20,000 - \$49,999 | 144 (48.5) | 15 (100.0) | 129 (46.1) | 6 (100.0) | 138 (47.4) | 61 (50.8) | 83 (46.9) | 29 (44.6) | 115 (49.6) | 56 (42.4) | 71 (49.7) | 54 (51.4) | 90 (46.9) |
| \$50,0000 - \$79,999 | 71 (23.9) | 0 (0.0) | 70 (25.0) | 0 (0.0) | 71 (24.4) | 24 (20.0) | 47 (26.6) | 19 (29.2) | 52 (22.4) | 29 (22.0) | 39 (27.3) | 19 (18.1) | 52 (27.1) |
| ≥ \$80,000 | 48 (16.2) | 0 (0.0) | 48 (17.1) | 0 (0.0) | 48 (16.5) | 16 (13.3) | 32 (18.1) | 14 (21.5) | 34 (14.7) | 25 (18.9) | 23 (16.1) | 17 (16.2) | 31 (16.1) |
| Missing | 34 (11.4) | 0 (0.0) | 33 (11.8) | 0 (0.0) | 34 (11.7) | 19 (15.8) | 15 (8.5) | 3 (4.6) | 31 (13.4) | 22 (16.7) | 10 (7.0) | 15 (14.3) | 19 (9.9) |
| ***Residential characteristics*** |  |  |  |  |  |  |  |  |  |  |  |  |  |
| Type of current residence |  |  |  |  |  |  |  |  |  |  |  |  |  |
| Detached house | 159 (53.5) | 9 (60.0) | 149 (53.2) | 0 (0.0) | 159 (54.6) | 63 (52.5) | 96 (54.2) | 39 (60.0) | 120 (51.7) | 72 (54.5) | 82 (57.3) | 56 (53.3) | 103 (53.6) |
| Duplex/triplex or Row house/town house | 54 (18.2) | 1 (6.7) | 52 (18.6) | 0 (0.0) | 54 (18.6) | 22 (18.3) | 32 (18.1) | 13 (20.0) | 41 (17.7) | 29 (22.0) | 20 (14.0) | 20 (19.0) | 34 (17.7) |
| Apartment | 52 (17.5) | 2 (13.3) | 50 (17.9) | 4 (66.7) | 48 (16.5) | 22 (18.3) | 30 (16.9) | 6 (9.2) | 46 (19.8) | 17 (12.9) | 27 (18.9) | 16 (15.2) | 36 (18.8) |
| Mobile home / trailer | 12 (4.0) | 1 (6.7) | 11 (3.9) | 1 (16.7) | 11 (3.8) | 4 (3.3) | 8 (4.5) | 2 (3.1) | 10 (4.3) | 4 (3.0) | 7 (4.9) | 3 (2.9) | 9 (4.7) |
| Other type of residence | 20 (6.7) | 2 (13.3) | 18 (6.4) | 1 (16.7) | 19 (6.5) | 9 (7.5) | 11 (6.2) | 5 (7.7) | 15 (6.5) | 10 (7.6) | 7 (4.9) | 10 (9.5) | 10 (5.2) |
| Missing | 0 (0.0) | 0 (0.0) | 0 (0.0) | 0 (0.0) | 0 (0.0) | 0 (0.0) | 0 (0.0) | 0 (0.0) | 0 (0.0) | 0 (0.0) | 0 (0.0) | 0 (0.0) | 0 (0.0) |
| Urbanicity/Rurality of current residence |  |  |  |  |  |  |  |  |  |  |  |  |  |
| Urban | 129 (43.4) | 9 (60.0) | 120 (42.9) | 6 (100.0) | 123 (42.3) | 59 (49.2) | 70 (39.5) | 29 (44.6) | 100 (43.1) | 62 (47.0) | 60 (42.0) | 52 (49.5) | 77 (40.1) |
| Suburban | 66 (22.2) | 1 (6.7) | 64 (22.9) | 0 (0.0) | 66 (22.7) | 20 (16.7) | 46 (26.0) | 14 (21.5) | 52 (22.4) | 28 (21.2) | 33 (23.1) | 18 (17.1) | 48 (25.0) |
| Small town | 58 (19.5) | 1 (6.7) | 56 (20.0) | 0 (0.0) | 58 (19.9) | 24 (20.0) | 34 (19.2) | 15 (23.1) | 43 (18.5) | 25 (18.9) | 29 (20.3) | 21 (20.0) | 37 (19.3) |
| Rural | 31 (10.4) | 3 (20.0) | 28 (10.0) | 0 (0.0) | 31 (10.7) | 14 (11.7) | 17 (9.6) | 7 (10.8) | 24 (10.3) | 12 (9.1) | 17 (11.9) | 11 (10.5) | 20 (10.4) |
| Other residence location | 4 (1.3) | 0 (0.0) | 4 (1.4) | 0 (0.0) | 4 (1.4) | 0 (0.0) | 4 (2.3) | 0 (0.0) | 4 (1.7) | 2 (1.5) | 2 (1.4) | 0 (0.0) | 4 (2.1) |
| Missing | 9 (3.0) | 1 (6.7) | 8 (2.9) | 0 (0.0) | 9 (3.1) | 3 (2.5) | 6 (3.4) | 0 (0.0) | 9 (3.9) | 3 (2.3) | 2 (1.4) | 3 (2.9) | 6 (3.1) |
| Duration of residency (months) | 148.6 ± 145.2 | 232.9 ± 176.8 | 143.9 ± 142.5 | 31.8 ± 30.7 | 151.0 ± 145.7 | 164.2 ± 138.8 | 137.4 ± 149.0 | 167.7 ± 151.9 | 143.0 ± 143.1 | 148.1 ± 131.7 | 162.3 ± 159.7 | 170.7 ± 146.8 | 135.9 ± 143.2 |
| ***Health behaviors and clinical characteristics*** |  |  |  |  |  |  |  |  |  |  |  |  |  |
| Current smoking |  |  |  |  |  |  |  |  |  |  |  |  |  |
| Yes | 43 (14.5) | 2 (13.3) | 41 (14.6) | 2 (33.3) | 41 (14.1) | 12 (10.0) | 31 (17.5) | 6 (9.2) | 37 (15.9) | 12 (9.1) | 25 (17.5) | 9 (8.6) | 34 (17.7) |
| No | 224 (75.4) | 13 (86.7) | 209 (74.6) | 4 (66.7) | 220 (75.6) | 92 (76.7) | 132 (74.6) | 57 (87.7) | 167 (72.0) | 101 (76.5) | 109 (76.2) | 84 (80.0) | 140 (72.9) |
| Missing | 30 (10.1) | 0 (0.0) | 30 (10.7) | 0 (0.0) | 30 (10.3) | 16 (13.3) | 14 (7.9) | 2 (3.1) | 28 (12.1) | 19 (14.4) | 9 (6.3) | 12 (11.4) | 18 (9.4) |
| Current alcohol use |  |  |  |  |  |  |  |  |  |  |  |  |  |
| Yes | 137 (46.1) | 9 (60.0) | 128 (45.7) | 3 (50.0) | 134 (46.0) | 49 (40.8) | 88 (49.7) | 34 (52.3) | 103 (44.4) | 55 (41.7) | 70 (49.0) | 45 (42.9) | 92 (47.9) |
| No | 97 (32.7) | 5 (33.3) | 90 (32.1) | 2 (33.3) | 95 (32.6) | 43 (35.8) | 54 (30.5) | 22 (33.8) | 75 (32.3) | 44 (33.3) | 48 (33.6) | 39 (37.1) | 58 (30.2) |
| Missing | 63 (21.2) | 1 (6.7) | 62 (22.1) | 1 (16.7) | 62 (21.3) | 28 (23.3) | 35 (19.8) | 9 (13.8) | 54 (23.3) | 33 (25.0) | 25 (17.5) | 21 (20.0) | 42 (21.9) |
| Body Mass Index (BMI, kg/m<sup>2</sup>) |  |  |  |  |  |  |  |  |  |  |  |  |  |
| Underweight (<18.5 kg/m<sup>2</sup>) | 3 (1.0) | 0 (0.0) | 3 (1.1) | 0 (0.0) | 3 (1.0) | 0 (0.0) | 3 (1.7) | 2 (3.1) | 1 (0.4) | 0 (0.0) | 3 (2.1) | 0 (0.0) | 3 (1.6) |
| Recommended weight (18.5 - < 25 kg/m<sup>2</sup>) | 45 (15.2) | 2 (13.3) | 43 (15.4) | 2 (33.3) | 43 (14.8) | 13 (10.8) | 32 (18.1) | 9 (13.8) | 36 (15.5) | 20 (15.2) | 24 (16.8) | 16 (15.2) | 29 (15.1) |
| Overweight (25 - < 30 kg/m<sup>2</sup>) | 75 (25.3) | 3 (20.0) | 71 (25.4) | 2 (33.3) | 73 (25.1) | 32 (26.7) | 43 (24.3) | 20 (30.8) | 55 (23.7) | 34 (25.8) | 35 (24.5) | 28 (26.7) | 47 (24.5) |
| Obesity (≥ 30 kg/m<sup>2</sup>) | 140 (47.1) | 10 (66.7) | 129 (46.1) | 2 (33.3) | 138 (47.4) | 58 (48.3) | 82 (46.3) | 31 (47.7) | 109 (47.0) | 57 (43.2) | 72 (50.3) | 48 (45.7) | 92 (47.9) |
| Missing | 34 (11.4) | 0 (0.0) | 34 (12.1) | 0 (0.0) | 34 (11.7) | 17 (14.2) | 17 (9.6) | 3 (4.6) | 31 (13.4) | 21 (15.9) | 9 (6.3) | 13 (12.4) | 21 (10.9) |
| Sleep medication use |  |  |  |  |  |  |  |  |  |  |  |  |  |
| Yes | 20 (6.7) | 0 (0.0) | 19 (6.8) | 0 (0.0) | 20 (6.9) | 10 (8.3) | 10 (5.6) | 8 (12.3) | 12 (5.2) | 15 (11.4) | 4 (2.8) | 12 (11.4) | 8 (4.2) |
| No | 271 (91.2) | 13 (86.7) | 257 (91.8) | 6 (100.0) | 265 (91.1) | 107 (89.2) | 164 (92.7) | 56 (86.2) | 215 (92.7) | 114 (86.4) | 137 (95.8) | 89 (84.8) | 182 (94.8) |
| Missing | 6 (2.0) | 2 (13.3) | 4 (1.4) | 0 (0.0) | 6 (2.1) | 3 (2.5) | 3 (1.7) | 1 (1.5) | 5 (2.2) | 3 (2.3) | 2 (1.4) | 4 (3.8) | 2 (1.0) |
| Physical activity<sup>9</sup> |  |  |  |  |  |  |  |  |  |  |  |  |  |
| Met physical activity guidelines | 35 (11.8) | 2 (13.3) | 33 (11.8) | 2 (33.3) | 33 (11.3) | 9 (7.5) | 26 (14.7) | 6 (9.2) | 29 (12.5) | 16 (12.1) | 16 (11.2) | 9 (8.6) | 26 (13.5) |
| Some physical activity | 225 (75.8) | 11 (73.3) | 212 (75.7) | 2 (33.3) | 223 (76.6) | 97 (80.8) | 128 (72.3) | 53 (81.5) | 172 (74.1) | 102 (77.3) | 110 (76.9) | 83 (79.0) | 142 (74.0) |
| No physical activity | 37 (12.5) | 2 (13.3) | 35 (12.5) | 2 (33.3) | 35 (12.0) | 14 (11.7) | 23 (13.0) | 6 (9.2) | 31 (13.4) | 14 (10.6) | 17 (11.9) | 13 (12.4) | 24 (12.5) |
| Missing | 0 (0.0) | 0 (0.0) | 0 (0.0) | 0 (0.0) | 0 (0.0) | 0 (0.0) | 0 (0.0) | 0 (0.0) | 0 (0.0) | 0 (0.0) | 0 (0.0) | 0 (0.0) | 0 (0.0) |
| ***Sleep health dimensions*** |  |  |  |  |  |  |  |  |  |  |  |  |  |
| Sleep duration |  |  |  |  |  |  |  |  |  |  |  |  |  |
| Short (< 7 hrs) | 184 (62.0) | 7 (46.7) | 177 (63.2) | 4 (66.7) | 180 (61.9) | 79 (65.8) | 105 (59.3) | 44 (67.7) | 140 (60.3) | 94 (71.2) | 78 (54.5) | 68 (64.8) | 116 (60.4) |
| Recommended(≥7 hrs) | 111 (37.4) | 8 (53.3) | 101 (36.1) | 2 (33.3) | 109 (37.5) | 41 (34.2) | 70 (39.5) | 21 (32.3) | 90 (38.8) | 38 (28.8) | 64 (44.8) | 37 (35.2) | 74 (38.5) |
| Missing | 2 (0.7) | 0 (0.0) | 2 (0.7) | 0 (0.0) | 2 (0.7) | 0 (0.0) | 2 (1.1) | 0 (0.0) | 2 (0.9) | 0 (0.0) | 1 (0.7) | 0 (0.0) | 2 (1.0) |
| Long sleep onset latency |  |  |  |  |  |  |  |  |  |  |  |  |  |
| Yes | 135 (45.5) | 10 (66.7) | 124 (44.3) | 1 (16.7) | 134 (46.0) | 64 (53.3) | 71 (40.1) | 33 (50.8) | 102 (44.0) | 62 (47.0) | 60 (42.0) | 56 (53.3) | 79 (41.1) |
| No | 161 (54.2) | 5 (33.3) | 155 (55.4) | 5 (83.3) | 156 (53.6) | 56 (46.7) | 105 (59.3) | 32 (49.2) | 129 (55.6) | 70 (53.0) | 82 (57.3) | 49 (46.7) | 112 (58.3) |
| Missing | 1 (0.3) | 0 (0.0) | 1 (0.4) | 0 (0.0) | 1 (0.3) | 0 (0.0) | 1 (0.6) | 0 (0.0) | 1 (0.4) | 0 (0.0) | 1 (0.7) | 0 (0.0) | 1 (0.5) |
| Sleep maintenance difficulty |  |  |  |  |  |  |  |  |  |  |  |  |  |
| Yes | 96 (32.3) | 4 (26.7) | 92 (32.9) | 0 (0.0) | 96 (33.0) | 49 (40.8) | 47 (26.6) | 26 (40.0) | 70 (30.2) | 42 (31.8) | 45 (31.5) | 41 (39.0) | 55 (28.6) |
| No | 193 (65.0) | 11 (73.3) | 180 (64.3) | 5 (83.3) | 188 (64.6) | 69 (57.5) | 124 (70.1) | 39 (60.0) | 154 (66.4) | 86 (65.2) | 96 (67.1) | 62 (59.0) | 131 (68.2) |
| Missing | 8 (2.7) | 0 (0.0) | 8 (2.9) | 1 (16.7) | 7 (2.4) | 2 (1.7) | 6 (3.4) | 0 (0.0) | 8 (3.4) | 4 (3.0) | 2 (1.4) | 2 (1.9) | 6 (3.1) |
| Daytime dysfunction |  |  |  |  |  |  |  |  |  |  |  |  |  |
| Yes | 6 (2.0) | 0 (0.0) | 6 (2.1) | 0 (0.0) | 6 (2.1) | 5 (4.2) | 1 (0.6) | 1 (1.5) | 5 (2.2) | 3 (2.3) | 3 (2.1) | 3 (2.9) | 3 (1.6) |
| No | 284 (95.6) | 14 (93.3) | 268 (95.7) | 5 (83.3) | 279 (95.9) | 110 (91.7) | 174 (98.3) | 64 (98.5) | 220 (94.8) | 128 (97.0) | 135 (94.4) | 99 (94.3) | 185 (96.4) |
| Missing | 7 (2.4) | 1 (6.7) | 6 (2.1) | 1 (16.7) | 6 (2.1) | 5 (4.2) | 2 (1.1) | 0 (0.0) | 7 (3.0) | 1 (0.8) | 5 (3.5) | 3 (2.9) | 4 (2.1) |
| Diagnosed insomnia |  |  |  |  |  |  |  |  |  |  |  |  |  |
| Yes | 9 (3.0) | 1 (6.7) | 8 (2.9) | 0 (0.0) | 9 (3.1) | 4 (3.3) | 5 (2.8) | 2 (3.1) | 7 (3.0) | 6 (4.5) | 3 (2.1) | 5 (4.8) | 4 (2.1) |
| No | 285 (96.0) | 14 (93.3) | 269 (96.1) | 6 (100.0) | 279 (95.9) | 115 (95.8) | 170 (96.0) | 63 (96.9) | 222 (95.7) | 124 (93.9) | 139 (97.2) | 99 (94.3) | 186 (96.9) |
| Missing | 3 (1.0) | 0 (0.0) | 3 (1.1) | 0 (0.0) | 3 (1.0) | 1 (0.8) | 2 (1.1) | 0 (0.0) | 3 (1.3) | 2 (1.5) | 1 (0.7) | 1 (1.0) | 2 (1.0) |
| Diagnosed sleep apnea |  |  |  |  |  |  |  |  |  |  |  |  |  |
| Yes | 42 (14.1) | 1 (6.7) | 41 (14.6) | 1 (16.7) | 41 (14.1) | 21 (17.5) | 21 (11.9) | 6 (9.2) | 36 (15.5) | 26 (19.7) | 14 (9.8) | 17 (16.2) | 25 (13.0) |
| No | 252 (84.8) | 14 (93.3) | 236 (84.3) | 5 (83.3) | 247 (84.9) | 98 (81.7) | 154 (87.0) | 59 (90.8) | 193 (83.2) | 104 (78.8) | 128 (89.5) | 87 (82.9) | 165 (85.9) |
| Missing | 3 (1.0) | 0 (0.0) | 3 (1.1) | 0 (0.0) | 3 (1.0) | 1 (0.8) | 2 (1.1) | 0 (0.0) | 3 (1.3) | 2 (1.5) | 1 (0.7) | 1 (1.0) | 2 (1.0) |
| Cumulative poor sleep score<sup>10</sup> |  |  |  |  |  |  |  |  |  |  |  |  |  |
| High | 63 (21.2) | 4 (26.7) | 59 (21.1) | 0 (0.0) | 63 (21.6) | 33 (27.5) | 30 (16.9) | 18 (27.7) | 45 (19.4) | 33 (25.0) | 27 (18.9) | 29 (27.6) | 34 (17.7) |
| Low | 233 (78.5) | 11 (73.3) | 220 (78.6) | 6 (100.0) | 227 (78.0) | 87 (72.5) | 146 (82.5) | 47 (72.3) | 186 (80.2) | 99 (75.0) | 115 (80.4) | 76 (72.4) | 157 (81.8) |
| Missing | 1 (0.3) | 0 (0.0) | 1 (0.4) | 0 (0.0) | 1 (0.3) | 0 (0.0) | 1 (0.6) | 0 (0.0) | 1 (0.4) | 0 (0.0) | 1 (0.7) | 0 (0.0) | 1 (0.5) |
| Latent class of multidimensional sleep<sup>11,12</sup> |  |  |  |  |  |  |  |  |  |  |  |  |  |
| Favorable sleep | 184 (62.17) | 8 (53.3) | 175 (62.7) | 5 (83.3) | 179 (61.7) | 64 (53.1) | 120 (68.4) | 35 (53.4) | 150 (64.6) | 76 (57.6) | 97 (68.3) | 56 (53.0) | 129 (67.2) |
| Poor sleep | 112 (37.83) | 7 (46.7) | 104 (37.3) | 1 (16.7) | 111 (38.3) | 56 (46.9) | 56 (31.6) | 30 (46.6) | 82 (35.4) | 56 (42.4) | 45 (31.7) | 49 (47.0) | 63 (32.8) |
| **Non-Hispanic White<sup>14</sup>** |  |  |  |  |  |  |  |  |  |  |  |  |  |
| **Characteristic** | **Total** | **Heating<sup>2</sup>** |  | **Cooling<sup>3</sup>** |  | **Moisture, mildew, or mold<sup>4</sup>** |  | **Renovations/repairs for anything other than moisture<sup>5</sup>** |  | **Pests<sup>6</sup>** |  | **Adverse housing conditions<sup>7</sup>** |  |
|  |  | **No** | **Yes** | **No** | **Yes** | **Yes** | **No** | **Yes** | **No** | **Yes** | **No** | **High** | **Low** |
| Total | 2,499 (81.6) | 171 (6.9) | 2,322 (93.1) | 105 (4.2) | 2,394 (95.8) | 1,116 (44.7) | 1,381 (55.3) | 750 (30.0) | 1,749 (70.0) | 1,036 (43.0) | 1,374 (57.0) | 975 (39.0) | 1,524 (61.0) |
| ***Sociodemographic characteristics*** |  |  |  |  |  |  |  |  |  |  |  |  |  |
| Age (years) | 54.6 ± 14.5 | 49.6 ± 15.3 | 54.9 ± 14.4 | 49.9 ± 15.7 | 54.8 ± 14.5 | 55.3 ± 14.0 | 53.9 ± 14.9 | 50.6 ± 14.3 | 56.2 ± 14.3 | 54.7 ± 14.4 | 55.1 ± 14.3 | 53.4 ± 14.5 | 55.3 ± 14.5 |
| Sex |  |  |  |  |  |  |  |  |  |  |  |  |  |
| Men | 798 (31.9) | 55 (32.2) | 740 (31.9) | 38 (36.2) | 760 (31.7) | 341 (30.6) | 456 (33.0) | 244 (32.5) | 554 (31.7) | 312 (30.1) | 466 (33.9) | 306 (31.4) | 492 (32.3) |
| Women | 1,699 (68.0) | 114 (66.7) | 1,582 (68.1) | 67 (63.8) | 1,632 (68.2) | 774 (69.4) | 924 (66.9) | 506 (67.5) | 1,193 (68.2) | 724 (69.9) | 906 (65.9) | 668 (68.5) | 1,031 (67.7) |
| Missing | 2 (0.1) | 2 (1.2) | 0 (0.0) | 0 (0.0) | 2 (0.1) | 1 (0.1) | 1 (0.1) | 0 (0.0) | 2 (0.1) | 0 (0.0) | 2 (0.1) | 1 (0.1) | 1 (0.1) |
| Educational attainment |  |  |  |  |  |  |  |  |  |  |  |  |  |
| ≤ High School/GED | 109 (4.4) | 8 (4.7) | 100 (4.3) | 3 (2.9) | 106 (4.4) | 34 (3.0) | 74 (5.4) | 23 (3.1) | 86 (4.9) | 42 (4.1) | 64 (4.7) | 27 (2.8) | 82 (5.4) |
| Some college/technical or vocational degree | 477 (19.1) | 29 (17.0) | 446 (19.2) | 12 (11.4) | 465 (19.4) | 191 (17.1) | 285 (20.6) | 135 (18.0) | 342 (19.6) | 195 (18.8) | 272 (19.8) | 171 (17.5) | 306 (20.1) |
| ≥ Bachelor’s degree | 1,700 (68.0) | 116 (67.8) | 1,581 (68.1) | 80 (76.2) | 1,620 (67.7) | 785 (70.3) | 915 (66.3) | 511 (68.1) | 1,189 (68.0) | 705 (68.1) | 928 (67.5) | 676 (69.3) | 1,024 (67.2) |
| Missing | 213 (8.5) | 18 (10.5) | 195 (8.4) | 10 (9.5) | 203 (8.5) | 106 (9.5) | 107 (7.7) | 81 (10.8) | 132 (7.5) | 94 (9.1) | 110 (8.0) | 101 (10.4) | 112 (7.3) |
| Annual household income |  |  |  |  |  |  |  |  |  |  |  |  |  |
| <\$20,000 - \$49,999 | 550 (22.0) | 61 (35.7) | 488 (21.0) | 38 (36.2) | 512 (21.4) | 257 (23.0) | 292 (21.1) | 141 (18.8) | 409 (23.4) | 179 (17.3) | 344 (25.0) | 194 (19.9) | 356 (23.4) |
| \$50,0000 - \$79,999 | 636 (25.5) | 36 (21.1) | 599 (25.8) | 21 (20.0) | 615 (25.7) | 271 (24.3) | 365 (26.4) | 201 (26.8) | 435 (24.9) | 259 (25.0) | 352 (25.6) | 239 (24.5) | 397 (26.0) |
| ≥ \$80,000 | 1,055 (42.2) | 55 (32.2) | 997 (42.9) | 33 (31.4) | 1,022 (42.7) | 469 (42.0) | 586 (42.4) | 320 (42.7) | 735 (42.0) | 488 (47.1) | 542 (39.4) | 432 (44.3) | 623 (40.9) |
| Missing | 258 (10.3) | 19 (11.1) | 238 (10.2) | 13 (12.4) | 245 (10.2) | 119 (10.7) | 138 (10.0) | 88 (11.7) | 170 (9.7) | 110 (10.6) | 136 (9.9) | 110 (11.3) | 148 (9.7) |
| ***Residential characteristics*** |  |  |  |  |  |  |  |  |  |  |  |  |  |
| Type of current residence |  |  |  |  |  |  |  |  |  |  |  |  |  |
| Detached house | 1,970 (78.8) | 107 (62.6) | 1,860 (80.1) | 66 (62.9) | 1,904 (79.5) | 897 (80.4) | 1,073 (77.7) | 619 (82.5) | 1,351 (77.2) | 858 (82.8) | 1,072 (78.0) | 802 (82.3) | 1,168 (76.6) |
| Duplex/triplex or Row house/town house | 205 (8.2) | 17 (9.9) | 188 (8.1) | 12 (11.4) | 193 (8.1) | 83 (7.4) | 122 (8.8) | 47 (6.3) | 158 (9.0) | 68 (6.6) | 127 (9.2) | 56 (5.7) | 149 (9.8) |
| Apartment | 202 (8.1) | 39 (22.8) | 162 (7.0) | 19 (18.1) | 183 (7.6) | 81 (7.3) | 120 (8.7) | 60 (8.0) | 142 (8.1) | 68 (6.6) | 100 (7.3) | 80 (8.2) | 122 (8.0) |
| Mobile home / trailer | 60 (2.4) | 2 (1.2) | 58 (2.5) | 1 (1.0) | 59 (2.5) | 31 (2.8) | 29 (2.1) | 4 (0.5) | 56 (3.2) | 22 (2.1) | 38 (2.8) | 14 (1.4) | 46 (3.0) |
| Other type of residence | 56 (2.2) | 5 (2.9) | 51 (2.2) | 5 (4.8) | 51 (2.1) | 24 (2.2) | 32 (2.3) | 17 (2.3) | 39 (2.2) | 19 (1.8) | 33 (2.4) | 21 (2.2) | 35 (2.3) |
| Missing | 6 (0.2) | 1 (0.6) | 3 (0.1) | 2 (1.9) | 4 (0.2) | 0 (0.0) | 5 (0.4) | 3 (0.4) | 3 (0.2) | 1 (0.1) | 4 (0.3) | 2 (0.2) | 4 (0.3) |
| Urbanicity/Rurality of current residence |  |  |  |  |  |  |  |  |  |  |  |  |  |
| Urban | 501 (20.0) | 58 (33.9) | 443 (19.1) | 29 (27.6) | 472 (19.7) | 230 (20.6) | 271 (19.6) | 154 (20.5) | 347 (19.8) | 218 (21.0) | 254 (18.5) | 211 (21.6) | 290 (19.0) |
| Suburban | 902 (36.1) | 25 (14.6) | 875 (37.7) | 19 (18.1) | 883 (36.9) | 402 (36.0) | 500 (36.2) | 268 (35.7) | 634 (36.2) | 384 (37.1) | 483 (35.2) | 333 (34.2) | 569 (37.3) |
| Small town | 554 (22.2) | 39 (22.8) | 514 (22.1) | 26 (24.8) | 528 (22.1) | 248 (22.2) | 306 (22.2) | 166 (22.1) | 388 (22.2) | 247 (23.8) | 292 (21.3) | 227 (23.3) | 327 (21.5) |
| Rural | 492 (19.7) | 45 (26.3) | 447 (19.3) | 26 (24.8) | 466 (19.5) | 214 (19.2) | 278 (20.1) | 151 (20.1) | 341 (19.5) | 168 (16.2) | 318 (23.1) | 188 (19.3) | 304 (19.9) |
| Other residence location | 29 (1.2) | 3 (1.8) | 26 (1.1) | 3 (2.9) | 26 (1.1) | 15 (1.3) | 14 (1.0) | 5 (0.7) | 24 (1.4) | 13 (1.3) | 15 (1.1) | 11 (1.1) | 18 (1.2) |
| Missing | 21 (0.8) | 1 (0.6) | 17 (0.7) | 2 (1.9) | 19 (0.8) | 7 (0.6) | 12 (0.9) | 6 (0.8) | 15 (0.9) | 6 (0.6) | 12 (0.9) | 5 (0.5) | 16 (1.0) |
| Duration of residency (months) | 156.6 ± 141.2 | 132.8 ± 166.0 | 158.3 ± 138.9 | 127.0 ± 156.5 | 157.9 ± 140.2 | 180.1 ± 143.4 | 137.5 ± 136.2 | 127.7 ± 127.6 | 169.0 ± 144.7 | 166.1 ± 140.9 | 156.1 ± 140.7 | 165.4 ± 144.6 | 150.9 ± 138.4 |
| ***Health behaviors and clinical characteristics*** |  |  |  |  |  |  |  |  |  |  |  |  |  |
| Current smoking |  |  |  |  |  |  |  |  |  |  |  |  |  |
| Yes | 147 (5.9) | 16 (9.4) | 129 (5.6) | 6 (5.7) | 141 (5.9) | 61 (5.5) | 85 (6.2) | 51 (6.8) | 96 (5.5) | 50 (4.8) | 90 (6.6) | 55 (5.6) | 92 (6.0) |
| No | 2,133 (85.4) | 136 (79.5) | 1,993 (85.8) | 88 (83.8) | 2,045 (85.4) | 949 (85.0) | 1,183 (85.7) | 616 (82.1) | 1,517 (86.7) | 890 (85.9) | 1,169 (85.1) | 816 (83.7) | 1,317 (86.4) |
| Missing | 219 (8.8) | 19 (11.1) | 200 (8.6) | 11 (10.5) | 208 (8.7) | 106 (9.5) | 113 (8.2) | 83 (11.1) | 136 (7.8) | 96 (9.3) | 115 (8.4) | 104 (10.7) | 115 (7.5) |
| Current alcohol use |  |  |  |  |  |  |  |  |  |  |  |  |  |
| Yes | 1,608 (64.3) | 107 (62.6) | 1,497 (64.5) | 71 (67.6) | 1,537 (64.2) | 690 (61.8) | 916 (66.3) | 480 (64.0) | 1,128 (64.5) | 665 (64.2) | 883 (64.3) | 603 (61.8) | 1,005 (65.9) |
| No | 566 (22.6) | 38 (22.2) | 526 (22.7) | 20 (19.0) | 546 (22.8) | 269 (24.1) | 297 (21.5) | 152 (20.3) | 414 (23.7) | 233 (22.5) | 318 (23.1) | 223 (22.9) | 343 (22.5) |
| Missing | 325 (13.0) | 26 (15.2) | 299 (12.9) | 14 (13.3) | 311 (13.0) | 157 (14.1) | 168 (12.2) | 118 (15.7) | 207 (11.8) | 138 (13.3) | 173 (12.6) | 149 (15.3) | 176 (11.5) |
| Body Mass Index (BMI, kg/m<sup>2</sup>) |  |  |  |  |  |  |  |  |  |  |  |  |  |
| Underweight (<18.5 kg/m<sup>2</sup>) | 35 (1.4) | 4 (2.3) | 31 (1.3) | 2 (1.9) | 33 (1.4) | 16 (1.4) | 19 (1.4) | 10 (1.3) | 25 (1.4) | 13 (1.3) | 21 (1.5) | 16 (1.6) | 19 (1.2) |
| Recommended weight (18.5 - < 25 kg/m<sup>2</sup>) | 886 (35.5) | 60 (35.1) | 826 (35.6) | 45 (42.9) | 841 (35.1) | 398 (35.7) | 488 (35.3) | 282 (37.6) | 604 (34.5) | 340 (32.8) | 507 (36.9) | 334 (34.3) | 552 (36.2) |
| Overweight (25 - < 30 kg/m<sup>2</sup>) | 713 (28.5) | 48 (28.1) | 662 (28.5) | 27 (25.7) | 686 (28.7) | 303 (27.2) | 409 (29.6) | 220 (29.3) | 493 (28.2) | 298 (28.8) | 393 (28.6) | 274 (28.1) | 439 (28.8) |
| Obesity (≥ 30 kg/m<sup>2</sup>) | 640 (25.6) | 37 (21.6) | 600 (25.8) | 17 (16.2) | 623 (26.0) | 285 (25.5) | 354 (25.6) | 156 (20.8) | 484 (27.7) | 286 (27.6) | 334 (24.3) | 241 (24.7) | 399 (26.2) |
| Missing | 225 (9.0) | 22 (12.9) | 203 (8.7) | 14 (13.3) | 211 (8.8) | 114 (10.2) | 111 (8.0) | 82 (10.9) | 143 (8.2) | 99 (9.6) | 119 (8.7) | 110 (11.3) | 115 (7.5) |
| Sleep medication use |  |  |  |  |  |  |  |  |  |  |  |  |  |
| Yes | 318 (12.7) | 13 (7.6) | 305 (13.1) | 8 (7.6) | 310 (12.9) | 145 (13.0) | 173 (12.5) | 97 (12.9) | 221 (12.6) | 156 (15.1) | 156 (11.4) | 125 (12.8) | 193 (12.7) |
| No | 2,149 (86.0) | 156 (91.2) | 1,989 (85.7) | 93 (88.6) | 2,056 (85.9) | 960 (86.0) | 1,189 (86.1) | 649 (86.5) | 1,500 (85.8) | 871 (84.1) | 1,195 (87.0) | 842 (86.4) | 1,307 (85.8) |
| Missing | 32 (1.3) | 2 (1.2) | 28 (1.2) | 4 (3.8) | 28 (1.2) | 11 (1.0) | 19 (1.4) | 4 (0.5) | 28 (1.6) | 9 (0.9) | 23 (1.7) | 8 (0.8) | 24 (1.6) |
| Physical activity<sup>9</sup> |  |  |  |  |  |  |  |  |  |  |  |  |  |
| Met physical activity guidelines | 403 (16.1) | 31 (18.1) | 371 (16.0) | 28 (26.7) | 375 (15.7) | 165 (14.8) | 238 (17.2) | 128 (17.1) | 275 (15.7) | 154 (14.9) | 227 (16.5) | 152 (15.6) | 251 (16.5) |
| Some physical activity | 1,918 (76.8) | 128 (74.9) | 1,787 (77.0) | 72 (68.6) | 1,846 (77.1) | 880 (78.9) | 1,038 (75.2) | 576 (76.8) | 1,342 (76.7) | 817 (78.9) | 1,041 (75.8) | 768 (78.8) | 1,150 (75.5) |
| No physical activity | 158 (6.3) | 8 (4.7) | 150 (6.5) | 3 (2.9) | 155 (6.5) | 61 (5.5) | 97 (7.0) | 38 (5.1) | 120 (6.9) | 58 (5.6) | 94 (6.8) | 46 (4.7) | 112 (7.3) |
| Missing | 20 (0.8) | 4 (2.3) | 14 (0.6) | 2 (1.9) | 18 (0.8) | 10 (0.9) | 8 (0.6) | 8 (1.1) | 12 (0.7) | 7 (0.7) | 12 (0.9) | 9 (0.9) | 11 (0.7) |
| ***Sleep health dimensions*** |  |  |  |  |  |  |  |  |  |  |  |  |  |
| Sleep duration |  |  |  |  |  |  |  |  |  |  |  |  |  |
| Short (< 7 hrs) | 814 (32.6) | 52 (30.4) | 758 (32.6) | 29 (27.6) | 785 (32.8) | 369 (33.1) | 444 (32.2) | 246 (32.8) | 568 (32.5) | 360 (34.7) | 430 (31.3) | 334 (34.3) | 480 (31.5) |
| Recommended (≥7 hrs) | 1,670 (66.8) | 119 (69.6) | 1,550 (66.8) | 74 (70.5) | 1,596 (66.7) | 741 (66.4) | 929 (67.3) | 501 (66.8) | 1,169 (66.8) | 672 (64.9) | 933 (67.9) | 637 (65.3) | 1,033 (67.8) |
| Missing | 15 (0.6) | 0 (0.0) | 14 (0.6) | 2 (1.9) | 13 (0.5) | 6 (0.5) | 8 (0.6) | 3 (0.4) | 12 (0.7) | 4 (0.4) | 11 (0.8) | 4 (0.4) | 11 (0.7) |
| Long sleep onset latency |  |  |  |  |  |  |  |  |  |  |  |  |  |
| Yes | 666 (26.7) | 49 (28.7) | 614 (26.4) | 24 (22.9) | 642 (26.8) | 297 (26.6) | 368 (26.6) | 208 (27.7) | 458 (26.2) | 281 (27.1) | 350 (25.5) | 269 (27.6) | 397 (26.0) |
| No | 1,818 (72.7) | 122 (71.3) | 1,694 (73.0) | 79 (75.2) | 1,739 (72.6) | 813 (72.8) | 1,005 (72.8) | 540 (72.0) | 1,278 (73.1) | 751 (72.5) | 1,013 (73.7) | 702 (72.0) | 1,116 (73.2) |
| Missing | 15 (0.6) | 0 (0.0) | 14 (0.6) | 2 (1.9) | 13 (0.5) | 6 (0.5) | 8 (0.6) | 2 (0.3) | 13 (0.7) | 4 (0.4) | 11 (0.8) | 4 (0.4) | 11 (0.7) |
| Sleep maintenance difficulty |  |  |  |  |  |  |  |  |  |  |  |  |  |
| Yes | 811 (32.5) | 47 (27.5) | 761 (32.8) | 32 (30.5) | 779 (32.5) | 378 (33.9) | 432 (31.3) | 249 (33.2) | 562 (32.1) | 327 (31.6) | 457 (33.3) | 316 (32.4) | 495 (32.5) |
| No | 1,656 (66.3) | 122 (71.3) | 1,532 (66.0) | 69 (65.7) | 1,587 (66.3) | 725 (65.0) | 931 (67.4) | 497 (66.3) | 1,159 (66.3) | 701 (67.7) | 893 (65.0) | 650 (66.7) | 1,006 (66.0) |
| Missing | 32 (1.3) | 2 (1.2) | 29 (1.2) | 4 (3.8) | 28 (1.2) | 13 (1.2) | 18 (1.3) | 4 (0.5) | 28 (1.6) | 8 (0.8) | 24 (1.7) | 9 (0.9) | 23 (1.5) |
| Daytime dysfunction |  |  |  |  |  |  |  |  |  |  |  |  |  |
| Yes | 38 (1.5) | 0 (0.0) | 38 (1.6) | 1 (1.0) | 37 (1.5) | 21 (1.9) | 17 (1.2) | 16 (2.1) | 22 (1.3) | 14 (1.4) | 22 (1.6) | 16 (1.6) | 22 (1.4) |
| No | 2,426 (97.1) | 168 (98.2) | 2,254 (97.1) | 102 (97.1) | 2,324 (97.1) | 1,079 (96.7) | 1,346 (97.5) | 726 (96.8) | 1,700 (97.2) | 1,010 (97.5) | 1,329 (96.7) | 950 (97.4) | 1,476 (96.9) |
| Missing | 35 (1.4) | 3 (1.8) | 30 (1.3) | 2 (1.9) | 33 (1.4) | 16 (1.4) | 18 (1.3) | 8 (1.1) | 27 (1.5) | 12 (1.2) | 23 (1.7) | 9 (0.9) | 26 (1.7) |
| Diagnosed insomnia |  |  |  |  |  |  |  |  |  |  |  |  |  |
| Yes | 64 (2.6) | 3 (1.8) | 60 (2.6) | 0 (0.0) | 64 (2.7) | 31 (2.8) | 33 (2.4) | 17 (2.3) | 47 (2.7) | 30 (2.9) | 32 (2.3) | 24 (2.5) | 40 (2.6) |
| No | 2,418 (96.8) | 168 (98.2) | 2,246 (96.7) | 103 (98.1) | 2,315 (96.7) | 1,079 (96.7) | 1,338 (96.9) | 731 (97.5) | 1,687 (96.5) | 1,001 (96.6) | 1,330 (96.8) | 947 (97.1) | 1,471 (96.5) |
| Missing | 17 (0.7) | 0 (0.0) | 16 (0.7) | 2 (1.9) | 15 (0.6) | 6 (0.5) | 10 (0.7) | 2 (0.3) | 15 (0.9) | 5 (0.5) | 12 (0.9) | 4 (0.4) | 13 (0.9) |
| Diagnosed sleep apnea |  |  |  |  |  |  |  |  |  |  |  |  |  |
| Yes | 295 (11.8) | 23 (13.5) | 272 (11.7) | 9 (8.6) | 286 (11.9) | 126 (11.3) | 169 (12.2) | 67 (8.9) | 228 (13.0) | 134 (12.9) | 155 (11.3) | 100 (10.3) | 195 (12.8) |
| No | 2,187 (87.5) | 148 (86.5) | 2,034 (87.6) | 94 (89.5) | 2,093 (87.4) | 984 (88.2) | 1,202 (87.0) | 681 (90.8) | 1,506 (86.1) | 897 (86.6) | 1,207 (87.8) | 871 (89.3) | 1,316 (86.4) |
| Missing | 17 (0.7) | 0 (0.0) | 16 (0.7) | 2 (1.9) | 15 (0.6) | 6 (0.5) | 10 (0.7) | 2 (0.3) | 15 (0.9) | 5 (0.5) | 12 (0.9) | 4 (0.4) | 13 (0.9) |
| Cumulative poor sleep score<sup>10</sup> |  |  |  |  |  |  |  |  |  |  |  |  |  |
| High | 281 (11.2) | 19 (11.1) | 259 (11.2) | 9 (8.6) | 272 (11.4) | 122 (10.9) | 158 (11.4) | 81 (10.8) | 200 (11.4) | 120 (11.6) | 152 (11.1) | 106 (10.9) | 175 (11.5) |
| Low | 2,204 (88.2) | 152 (88.9) | 2,050 (88.3) | 94 (89.5) | 2,110 (88.1) | 988 (88.5) | 1,216 (88.1) | 667 (88.9) | 1,537 (87.9) | 912 (88.0) | 1,212 (88.2) | 865 (88.7) | 1,339 (87.9) |
| Missing | 14 (0.6) | 0 (0.0) | 13 (0.6) | 2 (1.9) | 12 (0.5) | 6 (0.5) | 7 (0.5) | 2 (0.3) | 12 (0.7) | 4 (0.4) | 10 (0.7) | 4 (0.4) | 10 (0.7) |
| Latent class of multidimensional sleep<sup>11,12</sup> |  |  |  |  |  |  |  |  |  |  |  |  |  |
| Favorable sleep | 2,068 (82.98) | 143 (83.7) | 1,923 (83.0) | 90 (87.2) | 1,978 (82.8) | 925 (83.0) | 1,142 (83.0) | 621 (82.8) | 1,447 (83.0) | 857 (82.8) | 1,141 (83.4) | 811 (83.3) | 1,257 (82.8) |
| Poor sleep | 424 (17.02) | 28 (16.3) | 393 (17.0) | 13 (12.8) | 411 (17.2) | 189 (17.0) | 234 (17.0) | 129 (17.2) | 296 (17.0) | 178 (17.2) | 227 (16.6) | 162 (16.7) | 262 (17.2) |
| **Another race and ethnicity<sup>15</sup>** |  |  |  |  |  |  |  |  |  |  |  |  |  |
| **Characteristic** | **Total** | **Heating<sup>2</sup>** |  | **Cooling<sup>3</sup>** |  | **Moisture, mildew, or mold<sup>4</sup>** |  | **Renovations/repairs for anything other than moisture<sup>5</sup>** |  | **Pests<sup>6</sup>** |  | **Adverse housing conditions<sup>7</sup>** |  |
|  |  | **No** | **Yes** | **No** | **Yes** | **Yes** | **No** | **Yes** | **No** | **Yes** | **No** | **High** | **Low** |
| Total | 173 (5.6) | 16 (9.2) | 157 (90.8) | 9 (5.2) | 164 (94.8) | 76 (43.9) | 97 (56.1) | 56 (32.4) | 117 (67.6) | 66 (41.5) | 93 (58.5) | 71 (41.0) | 102 (59.0) |
| ***Sociodemographic characteristics*** |  |  |  |  |  |  |  |  |  |  |  |  |  |
| Age (years) | 45.2 ± 13.8 | 41.8 ± 13.7 | 45.6 ± 13.8 | 44.7 ± 14.8 | 45.2 ± 13.8 | 45.9 ± 13.4 | 44.7 ± 14.2 | 44.5 ± 13.4 | 45.6 ± 14.1 | 45.3 ± 13.3 | 45.9 ± 14.3 | 44.9 ± 12.7 | 45.5 ± 14.6 |
| Sex |  |  |  |  |  |  |  |  |  |  |  |  |  |
| Men | 49 (28.3) | 4 (25.0) | 45 (28.7) | 5 (55.6) | 44 (26.8) | 20 (26.3) | 29 (29.9) | 9 (16.1) | 40 (34.2) | 19 (28.8) | 26 (28.0) | 19 (26.8) | 30 (29.4) |
| Women | 123 (71.1) | 12 (75.0) | 111 (70.7) | 4 (44.4) | 119 (72.6) | 55 (72.4) | 68 (70.1) | 47 (83.9) | 76 (65.0) | 47 (71.2) | 66 (71.0) | 52 (73.2) | 71 (69.6) |
| Missing | 1 (0.6) | 0 (0.0) | 1 (0.6) | 0 (0.0) | 1 (0.6) | 1 (1.3) | 0 (0.0) | 0 (0.0) | 1 (0.9) | 0 (0.0) | 1 (1.1) | 0 (0.0) | 1 (1.0) |
| Educational attainment |  |  |  |  |  |  |  |  |  |  |  |  |  |
| ≤ High School/GED | 9 (5.2) | 0 (0.0) | 9 (5.7) | 0 (0.0) | 9 (5.5) | 2 (2.6) | 7 (7.2) | 4 (7.1) | 5 (4.3) | 3 (4.5) | 6 (6.5) | 3 (4.2) | 6 (5.9) |
| Some college/technical or vocational degree | 20 (11.6) | 3 (18.8) | 17 (10.8) | 0 (0.0) | 20 (12.2) | 13 (17.1) | 7 (7.2) | 4 (7.1) | 16 (13.7) | 10 (15.2) | 9 (9.7) | 9 (12.7) | 11 (10.8) |
| ≥ Bachelor’s degree | 122 (70.5) | 12 (75.0) | 110 (70.1) | 9 (100.0) | 113 (68.9) | 51 (67.1) | 71 (73.2) | 39 (69.6) | 83 (70.9) | 39 (59.1) | 70 (75.3) | 46 (64.8) | 76 (74.5) |
| Missing | 22 (12.7) | 1 (6.3) | 21 (13.4) | 0 (0.0) | 22 (13.4) | 10 (13.2) | 12 (12.4) | 9 (16.1) | 13 (11.1) | 14 (21.2) | 8 (8.6) | 13 (18.3) | 9 (8.8) |
| Annual household income |  |  |  |  |  |  |  |  |  |  |  |  |  |
| <\$20,000 - \$49,999 | 57 (32.9) | 6 (37.5) | 51 (32.5) | 3 (33.3) | 54 (32.9) | 22 (28.9) | 35 (36.1) | 19 (33.9) | 38 (32.5) | 18 (27.3) | 30 (32.3) | 21 (29.6) | 36 (35.3) |
| \$50,0000 - \$79,999 | 28 (16.2) | 2 (12.5) | 26 (16.6) | 0 (0.0) | 28 (17.1) | 13 (17.1) | 15 (15.5) | 9 (16.1) | 19 (16.2) | 8 (12.1) | 16 (17.2) | 8 (11.3) | 20 (19.6) |
| ≥ \$80,000 | 66 (38.2) | 7 (43.8) | 59 (37.6) | 6 (66.7) | 60 (36.6) | 31 (40.8) | 35 (36.1) | 19 (33.9) | 47 (40.2) | 26 (39.4) | 39 (41.9) | 29 (40.8) | 37 (36.3) |
| Missing | 22 (12.7) | 1 (6.3) | 21 (13.4) | 0 (0.0) | 22 (13.4) | 10 (13.2) | 12 (12.4) | 9 (16.1) | 13 (11.1) | 14 (21.2) | 8 (8.6) | 13 (18.3) | 9 (8.8) |
| ***Residential characteristics*** |  |  |  |  |  |  |  |  |  |  |  |  |  |
| Type of current residence |  |  |  |  |  |  |  |  |  |  |  |  |  |
| Detached house | 112 (64.7) | 7 (43.8) | 105 (66.9) | 7 (77.8) | 105 (64.0) | 46 (60.5) | 66 (68.0) | 37 (66.1) | 75 (64.1) | 45 (68.2) | 63 (67.7) | 43 (60.6) | 69 (67.6) |
| Duplex/triplex or Row house/town house | 17 (9.8) | 3 (18.8) | 14 (8.9) | 1 (11.1) | 16 (9.8) | 5 (6.6) | 12 (12.4) | 6 (10.7) | 11 (9.4) | 4 (6.1) | 12 (12.9) | 7 (9.9) | 10 (9.8) |
| Apartment | 31 (17.9) | 4 (25.0) | 27 (17.2) | 0 (0.0) | 31 (18.9) | 18 (23.7) | 13 (13.4) | 8 (14.3) | 23 (19.7) | 13 (19.7) | 10 (10.8) | 14 (19.7) | 17 (16.7) |
| Mobile home / trailer | 9 (5.2) | 1 (6.3) | 8 (5.1) | 0 (0.0) | 9 (5.5) | 6 (7.9) | 3 (3.1) | 3 (5.4) | 6 (5.1) | 3 (4.5) | 6 (6.5) | 5 (7.0) | 4 (3.9) |
| Other type of residence | 4 (2.3) | 1 (6.3) | 3 (1.9) | 1 (11.1) | 3 (1.8) | 1 (1.3) | 3 (3.1) | 2 (3.6) | 2 (1.7) | 1 (1.5) | 2 (2.2) | 2 (2.8) | 2 (2.0) |
| Missing | 0 (0.0) | 0 (0.0) | 0 (0.0) | 0 (0.0) | 0 (0.0) | 0 (0.0) | 0 (0.0) | 0 (0.0) | 0 (0.0) | 0 (0.0) | 0 (0.0) | 0 (0.0) | 0 (0.0) |
| Urbanicity/Rurality of current residence |  |  |  |  |  |  |  |  |  |  |  |  |  |
| Urban | 33 (19.1) | 9 (56.3) | 24 (15.3) | 3 (33.3) | 30 (18.3) | 17 (22.4) | 16 (16.5) | 8 (14.3) | 25 (21.4) | 11 (16.7) | 16 (17.2) | 17 (23.9) | 16 (15.7) |
| Suburban | 69 (39.9) | 1 (6.3) | 68 (43.3) | 2 (22.2) | 67 (40.9) | 27 (35.5) | 42 (43.3) | 21 (37.5) | 48 (41.0) | 30 (45.5) | 32 (34.4) | 24 (33.8) | 45 (44.1) |
| Small town | 38 (22.0) | 3 (18.8) | 35 (22.3) | 3 (33.3) | 35 (21.3) | 16 (21.1) | 22 (22.7) | 14 (25.0) | 24 (20.5) | 12 (18.2) | 25 (26.9) | 15 (21.1) | 23 (22.5) |
| Rural | 30 (17.3) | 3 (18.8) | 27 (17.2) | 1 (11.1) | 29 (17.7) | 16 (21.1) | 14 (14.4) | 12 (21.4) | 18 (15.4) | 12 (18.2) | 18 (19.4) | 15 (21.1) | 15 (14.7) |
| Other residence location | 1 (0.6) | 0 (0.0) | 1 (0.6) | 0 (0.0) | 1 (0.6) | 0 (0.0) | 1 (1.0) | 1 (1.8) | 0 (0.0) | 0 (0.0) | 1 (1.1) | 0 (0.0) | 1 (1.0) |
| Missing | 2 (1.2) | 0 (0.0) | 2 (1.3) | 0 (0.0) | 2 (1.2) | 0 (0.0) | 2 (2.1) | 0 (0.0) | 2 (1.7) | 1 (1.5) | 1 (1.1) | 0 (0.0) | 2 (2.0) |
| Duration of residency (months) | 98.0 ± 103.4 | 55.4 ± 37.7 | 102.4 ± 107.1 | 50.5 ± 33.6 | 100.3 ± 105.1 | 118.8 ± 118.8 | 81.8 ± 86.8 | 87.8 ± 109.6 | 103.1 ± 100.3 | 112.4 ± 107.7 | 96.4 ± 103.9 | 106.6 ± 116.9 | 91.9 ± 92.8 |
| ***Health behaviors and clinical characteristics*** |  |  |  |  |  |  |  |  |  |  |  |  |  |
| Current smoking |  |  |  |  |  |  |  |  |  |  |  |  |  |
| Yes | 6 (3.5) | 0 (0.0) | 6 (3.8) | 0 (0.0) | 6 (3.7) | 4 (5.3) | 2 (2.1) | 2 (3.6) | 4 (3.4) | 2 (3.0) | 3 (3.2) | 2 (2.8) | 4 (3.9) |
| No | 146 (84.4) | 15 (93.8) | 131 (83.4) | 9 (100.0) | 137 (83.5) | 63 (82.9) | 83 (85.6) | 45 (80.4) | 101 (86.3) | 50 (75.8) | 83 (89.2) | 56 (78.9) | 90 (88.2) |
| Missing | 21 (12.1) | 1 (6.3) | 20 (12.7) | 0 (0.0) | 21 (12.8) | 9 (11.8) | 12 (12.4) | 9 (16.1) | 12 (10.3) | 14 (21.2) | 7 (7.5) | 13 (18.3) | 8 (7.8) |
| Current alcohol use |  |  |  |  |  |  |  |  |  |  |  |  |  |
| Yes | 91 (52.6) | 9 (56.3) | 82 (52.2) | 6 (66.7) | 85 (51.8) | 42 (55.3) | 49 (50.5) | 32 (57.1) | 59 (50.4) | 32 (48.5) | 48 (51.6) | 39 (54.9) | 52 (51.0) |
| No | 42 (24.3) | 4 (25.0) | 38 (24.2) | 3 (33.3) | 39 (23.8) | 18 (23.7) | 24 (24.7) | 10 (17.9) | 32 (27.4) | 13 (19.7) | 28 (30.1) | 14 (19.7) | 28 (27.5) |
| Missing | 40 (23.1) | 3 (18.8) | 37 (23.6) | 0 (0.0) | 40 (24.4) | 16 (21.1) | 24 (24.7) | 14 (25.0) | 26 (22.2) | 21 (31.8) | 17 (18.3) | 18 (25.4) | 22 (21.6) |
| Body Mass Index (BMI, kg/m<sup>2</sup>) |  |  |  |  |  |  |  |  |  |  |  |  |  |
| Underweight (<18.5 kg/m<sup>2</sup>) | 4 (2.3) | 1 (6.3) | 3 (1.9) | 0 (0.0) | 4 (2.4) | 3 (3.9) | 1 (1.0) | 1 (1.8) | 3 (2.6) | 0 (0.0) | 4 (4.3) | 1 (1.4) | 3 (2.9) |
| Recommended weight (18.5 - < 25 kg/m<sup>2</sup>) | 72 (41.6) | 9 (56.3) | 63 (40.1) | 7 (77.8) | 65 (39.6) | 33 (43.4) | 39 (40.2) | 24 (42.9) | 48 (41.0) | 22 (33.3) | 42 (45.2) | 31 (43.7) | 41 (40.2) |
| Overweight (25 - < 30 kg/m<sup>2</sup>) | 38 (22.0) | 1 (6.3) | 37 (23.6) | 1 (11.1) | 37 (22.6) | 11 (14.5) | 27 (27.8) | 11 (19.6) | 27 (23.1) | 14 (21.2) | 21 (22.6) | 11 (15.5) | 27 (26.5) |
| Obesity (≥ 30 kg/m<sup>2</sup>) | 37 (21.4) | 4 (25.0) | 33 (21.0) | 1 (11.1) | 36 (22.0) | 19 (25.0) | 18 (18.6) | 11 (19.6) | 26 (22.2) | 16 (24.2) | 18 (19.4) | 15 (21.1) | 22 (21.6) |
| Missing | 22 (12.7) | 1 (6.3) | 21 (13.4) | 0 (0.0) | 22 (13.4) | 10 (13.2) | 12 (12.4) | 9 (16.1) | 13 (11.1) | 14 (21.2) | 8 (8.6) | 13 (18.3) | 9 (8.8) |
| Sleep medication use |  |  |  |  |  |  |  |  |  |  |  |  |  |
| Yes | 21 (12.1) | 1 (6.3) | 20 (12.7) | 0 (0.0) | 21 (12.8) | 11 (14.5) | 10 (10.3) | 12 (21.4) | 9 (7.7) | 11 (16.7) | 9 (9.7) | 13 (18.3) | 8 (7.8) |
| No | 150 (86.7) | 15 (93.8) | 135 (86.0) | 8 (88.9) | 142 (86.6) | 64 (84.2) | 86 (88.7) | 43 (76.8) | 107 (91.5) | 55 (83.3) | 82 (88.2) | 57 (80.3) | 93 (91.2) |
| Missing | 2 (1.2) | 0 (0.0) | 2 (1.3) | 1 (11.1) | 1 (0.6) | 1 (1.3) | 1 (1.0) | 1 (1.8) | 1 (0.9) | 0 (0.0) | 2 (2.2) | 1 (1.4) | 1 (1.0) |
| Physical activity<sup>9</sup> |  |  |  |  |  |  |  |  |  |  |  |  |  |
| Met physical activity guidelines | 24 (13.9) | 5 (31.3) | 19 (12.1) | 3 (33.3) | 21 (12.8) | 7 (9.2) | 17 (17.5) | 6 (10.7) | 18 (15.4) | 7 (10.6) | 15 (16.1) | 8 (11.3) | 16 (15.7) |
| Some physical activity | 134 (77.5) | 8 (50.0) | 126 (80.3) | 6 (66.7) | 128 (78.0) | 62 (81.6) | 72 (74.2) | 47 (83.9) | 87 (74.4) | 51 (77.3) | 71 (76.3) | 55 (77.5) | 79 (77.5) |
| No physical activity | 14 (8.1) | 2 (12.5) | 12 (7.6) | 0 (0.0) | 14 (8.5) | 6 (7.9) | 8 (8.2) | 3 (5.4) | 11 (9.4) | 8 (12.1) | 6 (6.5) | 7 (9.9) | 7 (6.9) |
| Missing | 1 (0.6) | 1 (6.3) | 0 (0.0) | 0 (0.0) | 1 (0.6) | 1 (1.3) | 0 (0.0) | 0 (0.0) | 1 (0.9) | 0 (0.0) | 1 (1.1) | 1 (1.4) | 0 (0.0) |
| ***Sleep health dimensions*** |  |  |  |  |  |  |  |  |  |  |  |  |  |
| Sleep duration |  |  |  |  |  |  |  |  |  |  |  |  |  |
| Short (< 7 hrs) | 75 (43.4) | 7 (43.8) | 68 (43.3) | 3 (33.3) | 72 (43.9) | 32 (42.1) | 43 (44.3) | 23 (41.1) | 52 (44.4) | 28 (42.4) | 41 (44.1) | 31 (43.7) | 44 (43.1) |
| Recommended (≥7 hrs) | 98 (56.6) | 9 (56.3) | 89 (56.7) | 6 (66.7) | 92 (56.1) | 44 (57.9) | 54 (55.7) | 33 (58.9) | 65 (55.6) | 38 (57.6) | 52 (55.9) | 40 (56.3) | 58 (56.9) |
| Missing | 0 (0.0) | 0 (0.0) | 0 (0.0) | 0 (0.0) | 0 (0.0) | 0 (0.0) | 0 (0.0) | 0 (0.0) | 0 (0.0) | 0 (0.0) | 0 (0.0) | 0 (0.0) | 0 (0.0) |
| Long sleep onset latency |  |  |  |  |  |  |  |  |  |  |  |  |  |
| Yes | 56 (32.4) | 3 (18.8) | 53 (33.8) | 2 (22.2) | 54 (32.9) | 25 (32.9) | 31 (32.0) | 21 (37.5) | 35 (29.9) | 28 (42.4) | 26 (28.0) | 26 (36.6) | 30 (29.4) |
| No | 117 (67.6) | 13 (81.3) | 104 (66.2) | 7 (77.8) | 110 (67.1) | 51 (67.1) | 66 (68.0) | 35 (62.5) | 82 (70.1) | 38 (57.6) | 67 (72.0) | 45 (63.4) | 72 (70.6) |
| Missing | 0 (0.0) | 0 (0.0) | 0 (0.0) | 0 (0.0) | 0 (0.0) | 0 (0.0) | 0 (0.0) | 0 (0.0) | 0 (0.0) | 0 (0.0) | 0 (0.0) | 0 (0.0) | 0 (0.0) |
| Sleep maintenance difficulty |  |  |  |  |  |  |  |  |  |  |  |  |  |
| Yes | 60 (34.7) | 6 (37.5) | 54 (34.4) | 3 (33.3) | 57 (34.8) | 35 (46.1) | 25 (25.8) | 24 (42.9) | 36 (30.8) | 23 (34.8) | 33 (35.5) | 32 (45.1) | 28 (27.5) |
| No | 110 (63.6) | 10 (62.5) | 100 (63.7) | 5 (55.6) | 105 (64.0) | 38 (50.0) | 72 (74.2) | 32 (57.1) | 78 (66.7) | 42 (63.6) | 58 (62.4) | 37 (52.1) | 73 (71.6) |
| Missing | 3 (1.7) | 0 (0.0) | 3 (1.9) | 1 (11.1) | 2 (1.2) | 3 (3.9) | 0 (0.0) | 0 (0.0) | 3 (2.6) | 1 (1.5) | 2 (2.2) | 2 (2.8) | 1 (1.0) |
| Daytime dysfunction |  |  |  |  |  |  |  |  |  |  |  |  |  |
| Yes | 5 (2.9) | 1 (6.3) | 4 (2.5) | 1 (11.1) | 4 (2.4) | 2 (2.6) | 3 (3.1) | 2 (3.6) | 3 (2.6) | 2 (3.0) | 3 (3.2) | 3 (4.2) | 2 (2.0) |
| No | 166 (96.0) | 15 (93.8) | 151 (96.2) | 7 (77.8) | 159 (97.0) | 73 (96.1) | 93 (95.9) | 54 (96.4) | 112 (95.7) | 64 (97.0) | 88 (94.6) | 67 (94.4) | 99 (97.1) |
| Missing | 2 (1.2) | 0 (0.0) | 2 (1.3) | 1 (11.1) | 1 (0.6) | 1 (1.3) | 1 (1.0) | 0 (0.0) | 2 (1.7) | 0 (0.0) | 2 (2.2) | 1 (1.4) | 1 (1.0) |
| Diagnosed insomnia |  |  |  |  |  |  |  |  |  |  |  |  |  |
| Yes | 11 (6.4) | 1 (6.3) | 10 (6.4) | 0 (0.0) | 11 (6.7) | 6 (7.9) | 5 (5.2) | 4 (7.1) | 7 (6.0) | 4 (6.1) | 6 (6.5) | 6 (8.5) | 5 (4.9) |
| No | 161 (93.1) | 15 (93.8) | 146 (93.0) | 8 (88.9) | 153 (93.3) | 69 (90.8) | 92 (94.8) | 52 (92.9) | 109 (93.2) | 62 (93.9) | 86 (92.5) | 64 (90.1) | 97 (95.1) |
| Missing | 1 (0.6) | 0 (0.0) | 1 (0.6) | 1 (11.1) | 0 (0.0) | 1 (1.3) | 0 (0.0) | 0 (0.0) | 1 (0.9) | 0 (0.0) | 1 (1.1) | 1 (1.4) | 0 (0.0) |
| Diagnosed sleep apnea |  |  |  |  |  |  |  |  |  |  |  |  |  |
| Yes | 13 (7.5) | 0 (0.0) | 13 (8.3) | 0 (0.0) | 13 (7.9) | 6 (7.9) | 7 (7.2) | 6 (10.7) | 7 (6.0) | 7 (10.6) | 5 (5.4) | 6 (8.5) | 7 (6.9) |
| No | 159 (91.9) | 16 (100.0) | 143 (91.1) | 8 (88.9) | 151 (92.1) | 69 (90.8) | 90 (92.8) | 50 (89.3) | 109 (93.2) | 59 (89.4) | 87 (93.5) | 64 (90.1) | 95 (93.1) |
| Missing | 1 (0.6) | 0 (0.0) | 1 (0.6) | 1 (11.1) | 0 (0.0) | 1 (1.3) | 0 (0.0) | 0 (0.0) | 1 (0.9) | 0 (0.0) | 1 (1.1) | 1 (1.4) | 0 (0.0) |
| Cumulative poor sleep score<sup>10</sup> |  |  |  |  |  |  |  |  |  |  |  |  |  |
| High | 26 (15.0) | 2 (12.5) | 24 (15.3) | 1 (11.1) | 25 (15.2) | 14 (18.4) | 12 (12.4) | 10 (17.9) | 16 (13.7) | 11 (16.7) | 14 (15.1) | 13 (18.3) | 13 (12.7) |
| Low | 147 (85.0) | 14 (87.5) | 133 (84.7) | 8 (88.9) | 139 (84.8) | 62 (81.6) | 85 (87.6) | 46 (82.1) | 101 (86.3) | 55 (83.3) | 79 (84.9) | 58 (81.7) | 89 (87.3) |
| Missing | 0 (0.0) | 0 (0.0) | 0 (0.0) | 0 (0.0) | 0 (0.0) | 0 (0.0) | 0 (0.0) | 0 (0.0) | 0 (0.0) | 0 (0.0) | 0 (0.0) | 0 (0.0) | 0 (0.0) |
| Latent class of multidimensional sleep<sup>11,12</sup> |  |  |  |  |  |  |  |  |  |  |  |  |  |
| Favorable sleep | 110 (63.57) | 11 (68.8) | 99 (63.0) | 7 (77.8) | 103 (62.8) | 43 (56.6) | 67 (69.1) | 29 (51.8) | 81 (69.2) | 38 (57.6) | 62 (66.6) | 37 (52.1) | 73 (71.5) |
| Poor sleep | 63 (36.43) | 5 (31.3) | 58 (37.0) | 2 (22.2) | 61 (37.2) | 33 (43.4) | 30 (30.9) | 27 (48.2) | 36 (30.8) | 28 (42.4) | 31 (33.4) | 34 (47.9) | 29 (28.5) |

Data are presented as mean ± standard deviation or n (%).
<sup>1</sup>Missing race and ethnicity: n = 8
<sup>2</sup>Absence of a central heating system was assessed by asking participants, 'Does your current residence have a central heating system with ducts that blow air into most rooms?'. Participants responded 'yes' or 'no'.
<sup>3</sup>Absence of a cooling system was assessed by asking participants, 'Do you use air conditioning to cool your current residence?'. Participants responded 'yes' or 'no'.
<sup>4</sup>Moisture, mildew, or mold was assessed by asking participants four questions regarding dampness, mildew odor or musty smell, renovations/repairs due to moisture damage, and presence of mold: '(1) During the past 12 months, has there been water or dampness in your residence from broken pipes, leaks, heavy rain, or floods', dichotomized as 'yes' or 'no'; (2) 'How many weeks in the last 52 weeks (1 year) has your residence had a mildew odor or musty smell', dichotomized as 'yes' for ≥1 week and 'no' for 0 weeks; (3) 'During the time you have lived there, have there been renovations or repairs (due to moisture damage) in your residence?', dichotomized as 'yes' or 'no'; and (4) 'How many weeks in the last 52 weeks (1 year) have you noticed mold in our residence dichotomized as 'yes' for ≥ 1 week and 'no' for 0 weeks. The responses to the prior four questions to capture moisture, mildew, or mold were combined and dichotomized as ‘yes’ if participants responded ‘yes’ or ‘1 or more weeks’ to any of the questions versus ‘no’ if participants responded ‘no’ or ‘0 weeks’ to all the questions. Further, if participants left ≤3 responses blank but reported ‘no’ to at least one question about moisture, mildew, or mold (~4% of observations), response was categorized as ‘no’. If participants did not respond to any of the four questions, moisture, mildew, or mold was coded as missing.
<sup>5</sup>Renovations/repairs for anything other than moisture was assessed by asking participants, 'Other than for moisture damage, has there been painting, wall-papering, or floor refinishing in your current residence during the past 12 months?'. Participants responded 'yes' or 'no'.
<sup>6</sup>Pests was assessed by asking participants, 'During the time you have been living in your current residence, has your residence ever been treated regularly with insecticides or pesticides, either by you or someone else?'. Participants responded 'yes' or 'no'.
<sup>7</sup>Adverse housing conditions is a cumulative measure of all adverse physical housing conditions. This was defined as 'High' if participants reported ≥ 2 housing exposures and 'Low' if participants reported < 2 housing exposures.
<sup>8</sup>Missing housing conditions among Hispanics or Latinos: 'Heating' (n = 2); 'Pests' (n = 7)
<sup>9</sup>Individuals reported physical activity responding to three questions: (1) 'Times per week on average spent exercising more than 15 minutes - mild exercise', (2) 'Times per week on average spent exercising more than 15 minutes - moderate exercise', and (3) 'Times per week on average spent exercising more than 15 minutes - strenuous exercise'. Physical activity was defined as 'Met physical activity requirements' if participants reported any combination of having 75 minutes of strenuous exercise or 150 minutes of moderate exercise, 'Some physical activity' if participants reported any amount of exercise less than 75 minutes of strenuous exercise or 150 minutes of moderate exercise, and 'No physical activity if participants reported 0 times per week for mild, moderate, and strenuous exercise.
<sup>10</sup>Cumulative poor sleep score was derived by allotting one point per sleep dimension. High poor sleep score was defined as having a score of ≥ 3 sleep health dimensions. Low poor sleep score was defined as having a score of < 3 sleep health dimensions.
<sup>11</sup>The sum counts may not match the total N because pooled estimates are based on averaged class proportions across imputations. Pooled results reflect averaged proportions rather than raw counts.
<sup>12</sup>Multiple imputation was applied only to the covariates in the latent class model. Since latent class indicators were not imputed, individuals missing all latent class indicators could not be assigned a posterior class probability and as such, were excluded from the latent class frequency counts.
<sup>13</sup>Missing housing conditions among Non-Hispanic Blacks: 'Heating' (n = 2); 'Pests' (n = 22)
<sup>14</sup>Missing housing conditions among Non-Hispanic Whites: 'Heating' (n = 6); 'Moisture, mildew, or mold' (n = 2); 'Pests' (n = 132)
<sup>15</sup>Missing housing conditions among Another race and ethnicities: 'Pests' (n = 14)

**Supplemental Table 7.**
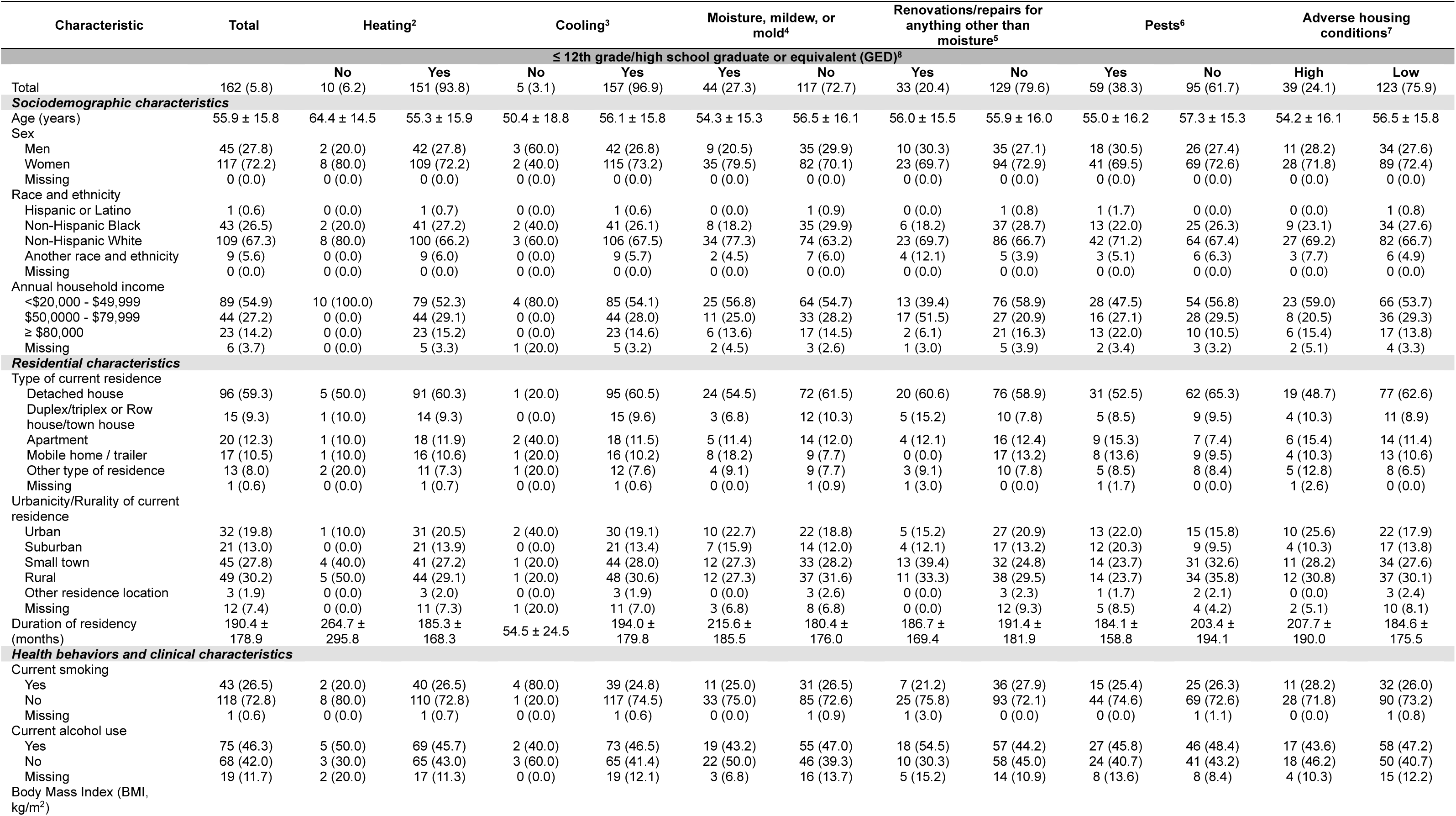
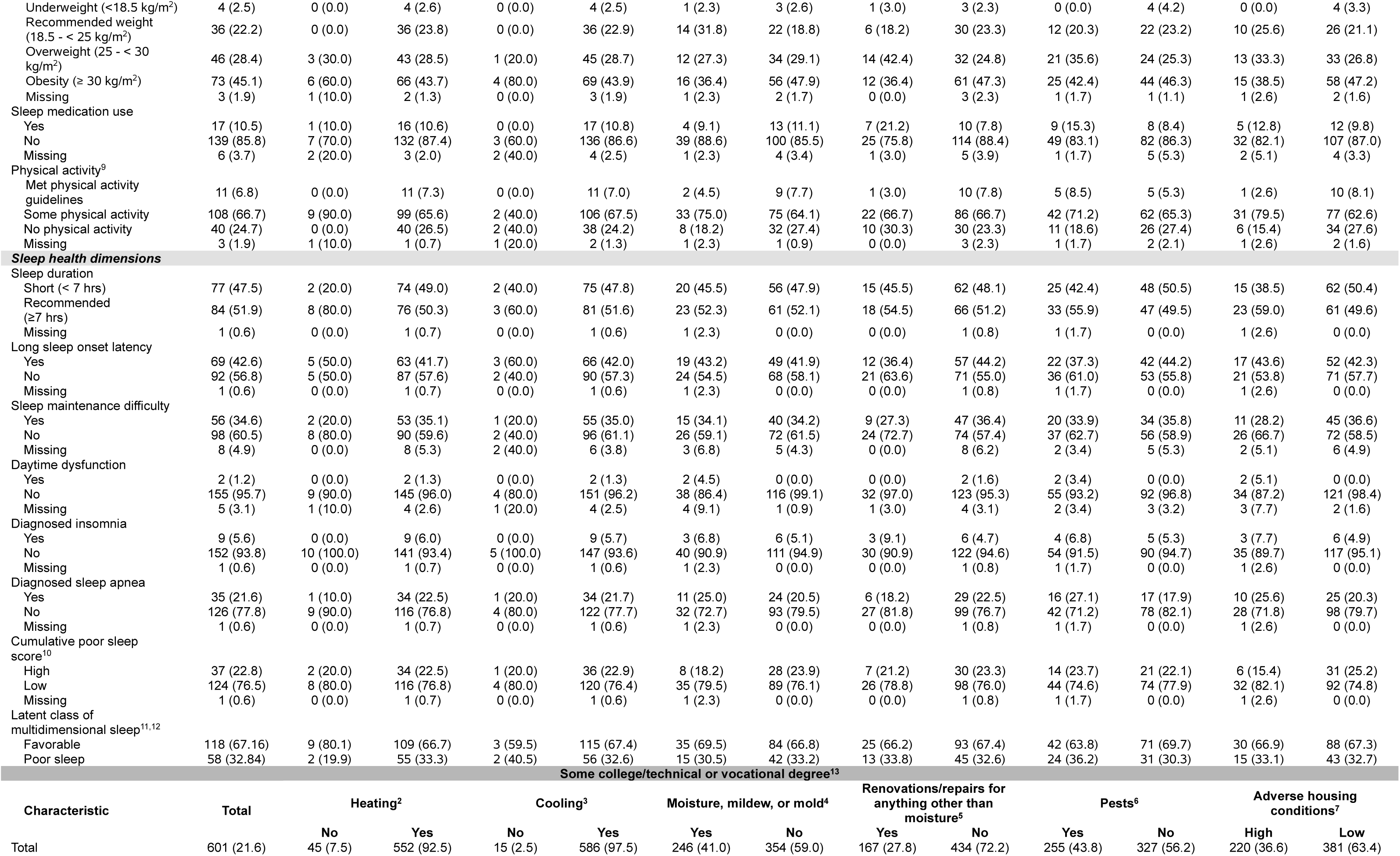
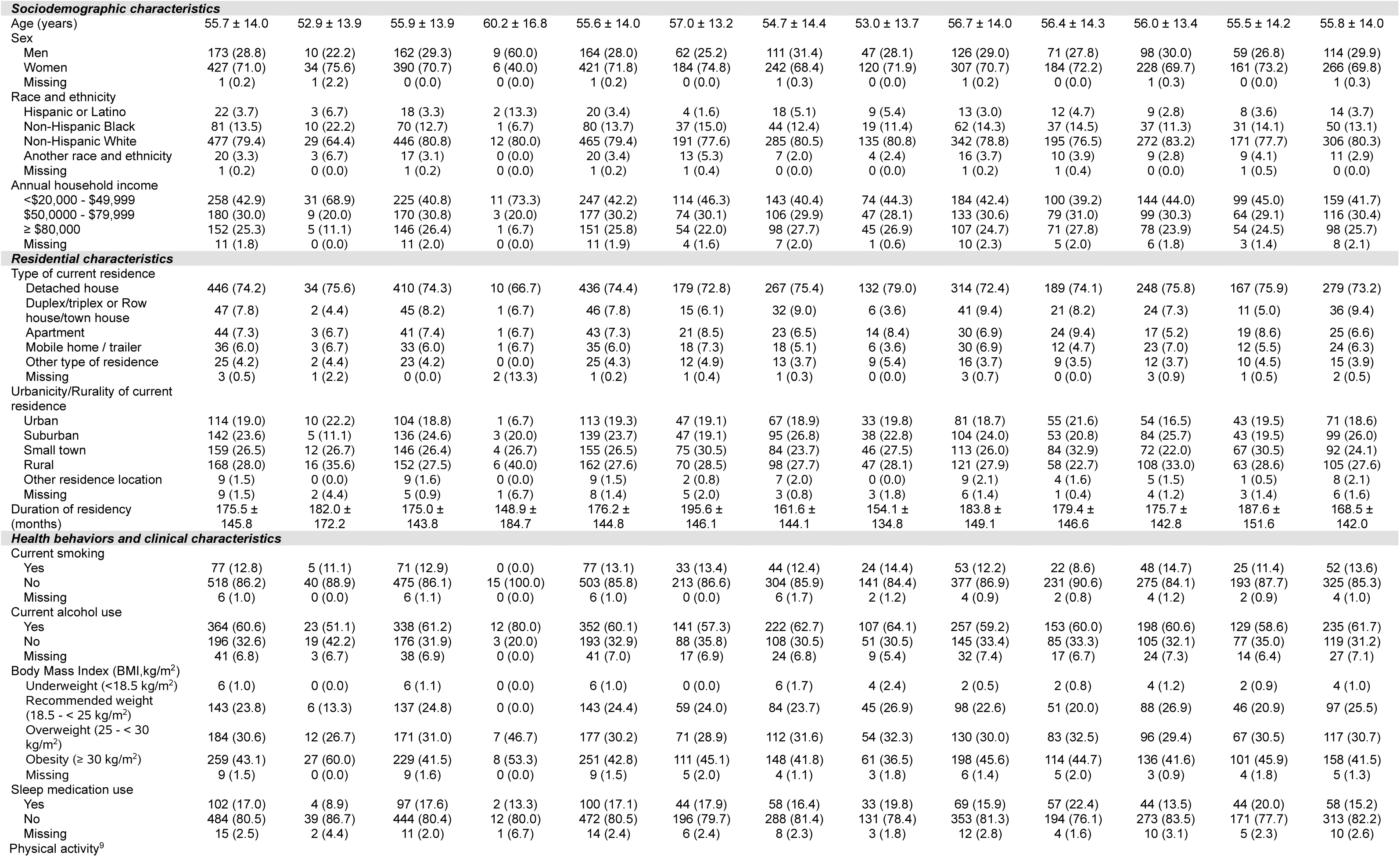
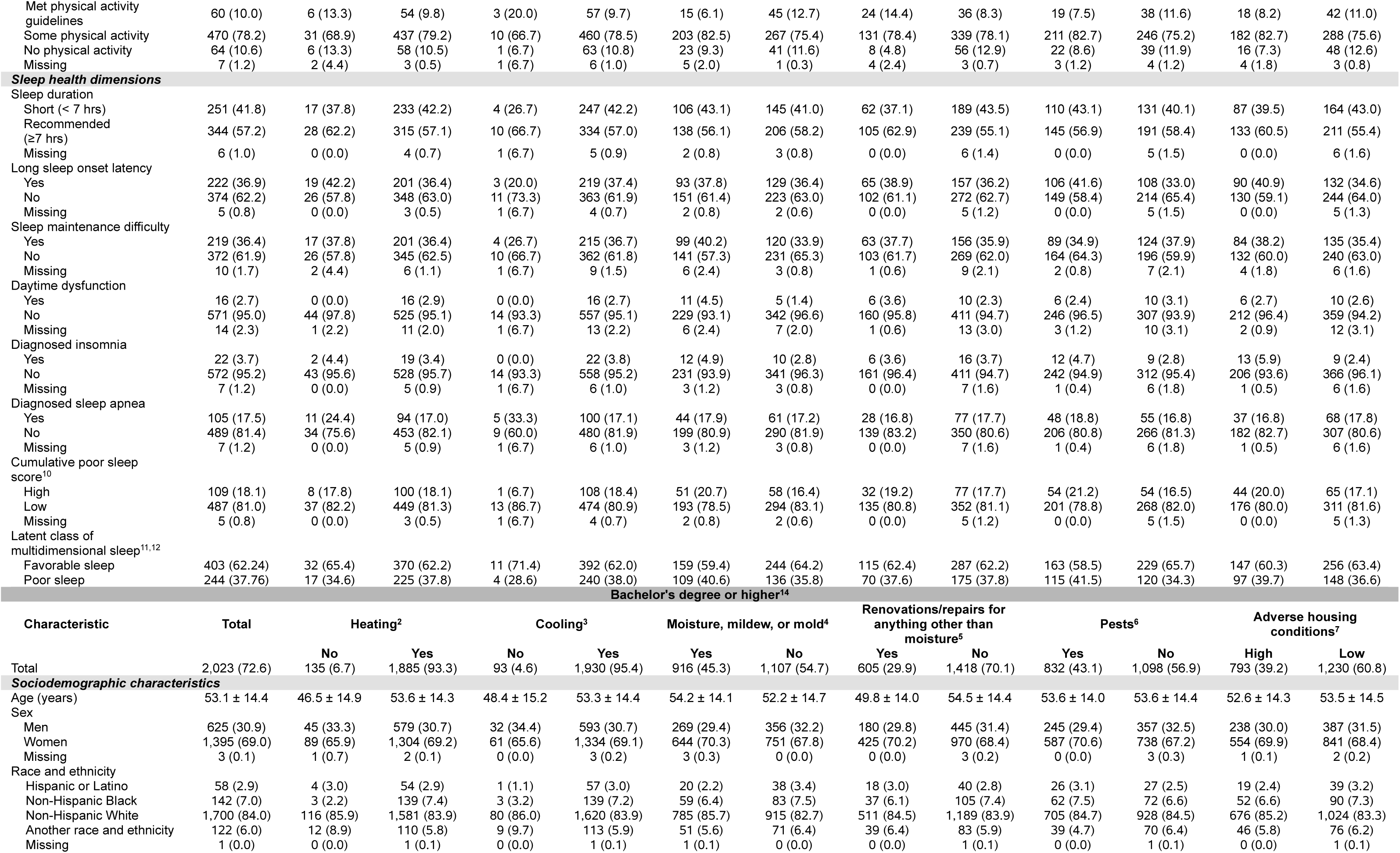
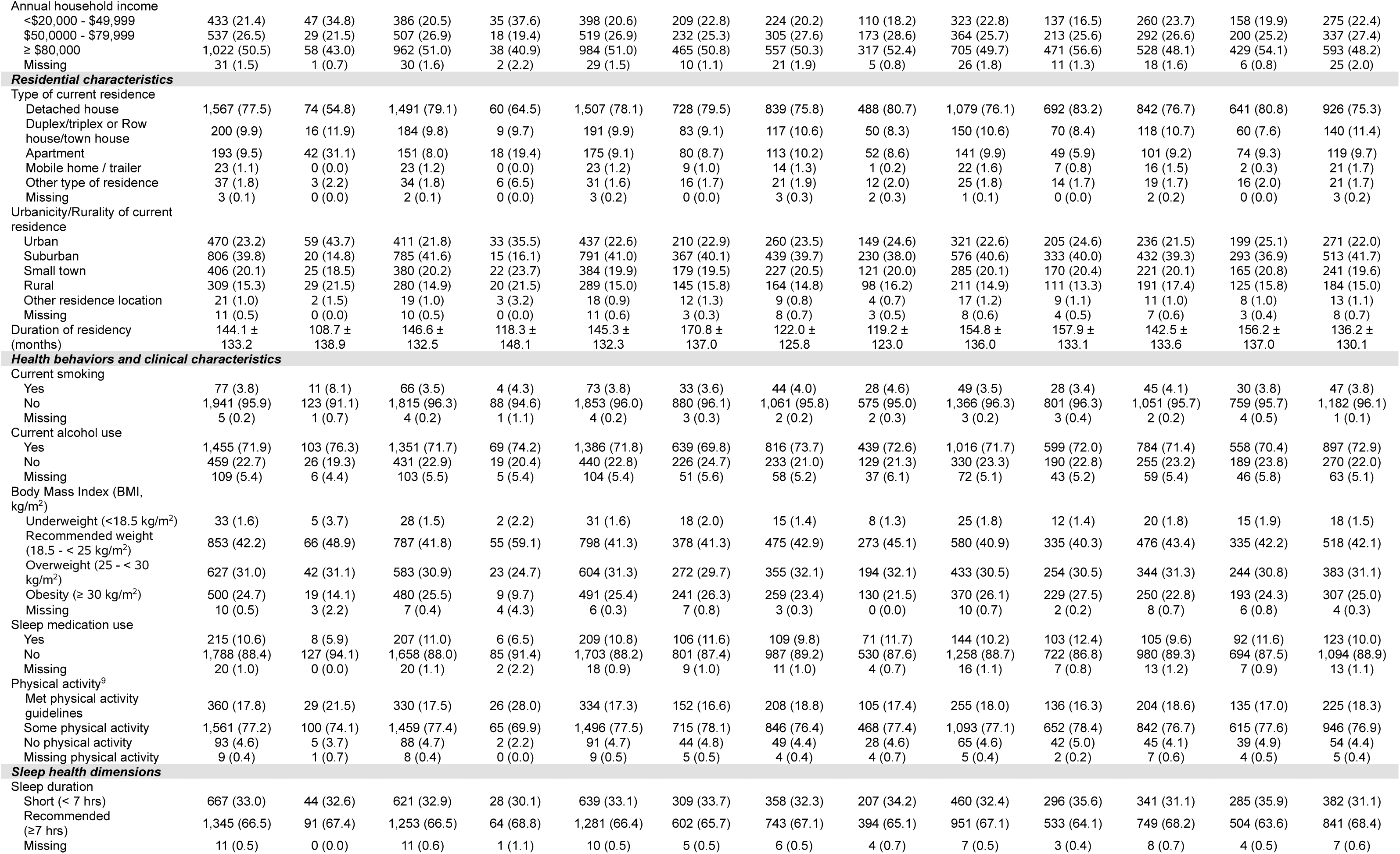
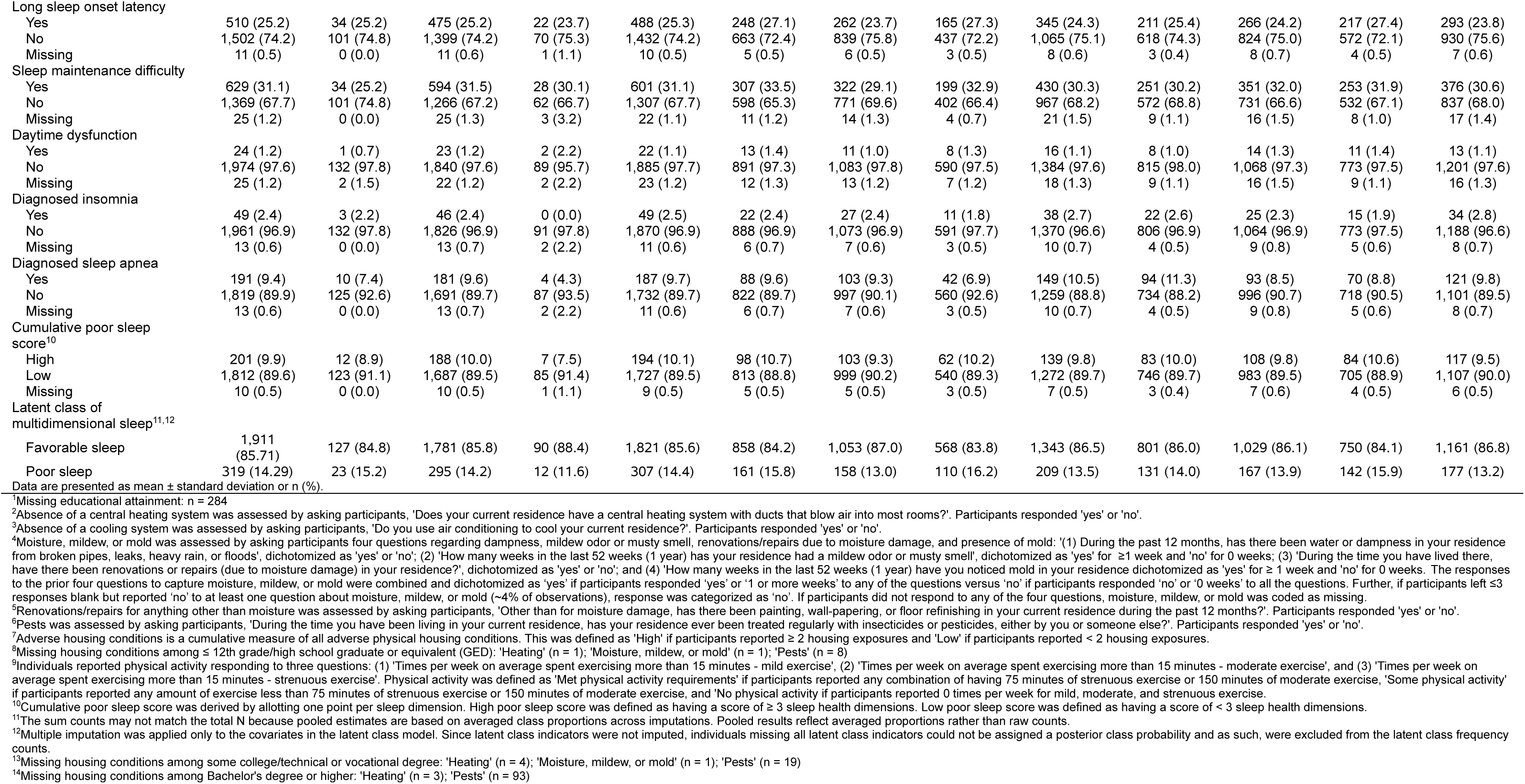
Sociodemographic characteristics, health behaviors, clinical characteristics, residential characteristics, and sleep health dimensions of PEGS participants (n = 3,070) by housing condition and educational attainment^1^.

| **Characteristic** | **Total** | **Heating<sup>2</sup>** |  | **Cooling<sup>3</sup>** |  | **Moisture, mildew, or mold<sup>4</sup>** |  | **Renovations/repairs for anything other than moisture<sup>5</sup>** |  | **Pests<sup>6</sup>** |  | **Adverse housing conditions<sup>7</sup>** |  |
|---|---|---|---|---|---|---|---|---|---|---|---|---|---|
| **≤ 12th grade/high school graduate or equivalent (GED)<sup>8</sup>** |  |  |  |  |  |  |  |  |  |  |  |  |  |
|  |  | **No** | **Yes** | **No** | **Yes** | **Yes** | **No** | **Yes** | **No** | **Yes** | **No** | **High** | **Low** |
| Total | 162 (5.8) | 10 (6.2) | 151 (93.8) | 5 (3.1) | 157 (96.9) | 44 (27.3) | 117 (72.7) | 33 (20.4) | 129 (79.6) | 59 (38.3) | 95 (61.7) | 39 (24.1) | 123 (75.9) |
| ***Sociodemographic characteristics*** |  |  |  |  |  |  |  |  |  |  |  |  |  |
| Age (years) | 55.9 ± 15.8 | 64.4 ± 14.5 | 55.3 ± 15.9 | 50.4 ± 18.8 | 56.1 ± 15.8 | 54.3 ± 15.3 | 56.5 ± 16.1 | 56.0 ± 15.5 | 55.9 ± 16.0 | 55.0 ± 16.2 | 57.3 ± 15.3 | 54.2 ± 16.1 | 56.5 ± 15.8 |
| Sex |  |  |  |  |  |  |  |  |  |  |  |  |  |
| Men | 45 (27.8) | 2 (20.0) | 42 (27.8) | 3 (60.0) | 42 (26.8) | 9 (20.5) | 35 (29.9) | 10 (30.3) | 35 (27.1) | 18 (30.5) | 26 (27.4) | 11 (28.2) | 34 (27.6) |
| Women | 117 (72.2) | 8 (80.0) | 109 (72.2) | 2 (40.0) | 115 (73.2) | 35 (79.5) | 82 (70.1) | 23 (69.7) | 94 (72.9) | 41 (69.5) | 69 (72.6) | 28 (71.8) | 89 (72.4) |
| Missing | 0 (0.0) | 0 (0.0) | 0 (0.0) | 0 (0.0) | 0 (0.0) | 0 (0.0) | 0 (0.0) | 0 (0.0) | 0 (0.0) | 0 (0.0) | 0 (0.0) | 0 (0.0) | 0 (0.0) |
| Race and ethnicity |  |  |  |  |  |  |  |  |  |  |  |  |  |
| Hispanic or Latino | 1 (0.6) | 0 (0.0) | 1 (0.7) | 0 (0.0) | 1 (0.6) | 0 (0.0) | 1 (0.9) | 0 (0.0) | 1 (0.8) | 1 (1.7) | 0 (0.0) | 0 (0.0) | 1 (0.8) |
| Non-Hispanic Black | 43 (26.5) | 2 (20.0) | 41 (27.2) | 2 (40.0) | 41 (26.1) | 8 (18.2) | 35 (29.9) | 6 (18.2) | 37 (28.7) | 13 (22.0) | 25 (26.3) | 9 (23.1) | 34 (27.6) |
| Non-Hispanic White | 109 (67.3) | 8 (80.0) | 100 (66.2) | 3 (60.0) | 106 (67.5) | 34 (77.3) | 74 (63.2) | 23 (69.7) | 86 (66.7) | 42 (71.2) | 64 (67.4) | 27 (69.2) | 82 (66.7) |
| Another race and ethnicity | 9 (5.6) | 0 (0.0) | 9 (6.0) | 0 (0.0) | 9 (5.7) | 2 (4.5) | 7 (6.0) | 4 (12.1) | 5 (3.9) | 3 (5.1) | 6 (6.3) | 3 (7.7) | 6 (4.9) |
| Missing | 0 (0.0) | 0 (0.0) | 0 (0.0) | 0 (0.0) | 0 (0.0) | 0 (0.0) | 0 (0.0) | 0 (0.0) | 0 (0.0) | 0 (0.0) | 0 (0.0) | 0 (0.0) | 0 (0.0) |
| Annual household income |  |  |  |  |  |  |  |  |  |  |  |  |  |
| <\$20,000 - \$49,999 | 89 (54.9) | 10 (100.0) | 79 (52.3) | 4 (80.0) | 85 (54.1) | 25 (56.8) | 64 (54.7) | 13 (39.4) | 76 (58.9) | 28 (47.5) | 54 (56.8) | 23 (59.0) | 66 (53.7) |
| \$50,0000 - \$79,999 | 44 (27.2) | 0 (0.0) | 44 (29.1) | 0 (0.0) | 44 (28.0) | 11 (25.0) | 33 (28.2) | 17 (51.5) | 27 (20.9) | 16 (27.1) | 28 (29.5) | 8 (20.5) | 36 (29.3) |
| ≥ \$80,000 | 23 (14.2) | 0 (0.0) | 23 (15.2) | 0 (0.0) | 23 (14.6) | 6 (13.6) | 17 (14.5) | 2 (6.1) | 21 (16.3) | 13 (22.0) | 10 (10.5) | 6 (15.4) | 17 (13.8) |
| Missing | 6 (3.7) | 0 (0.0) | 5 (3.3) | 1 (20.0) | 5 (3.2) | 2 (4.5) | 3 (2.6) | 1 (3.0) | 5 (3.9) | 2 (3.4) | 3 (3.2) | 2 (5.1) | 4 (3.3) |
| ***Residential characteristics*** |  |  |  |  |  |  |  |  |  |  |  |  |  |
| Type of current residence |  |  |  |  |  |  |  |  |  |  |  |  |  |
| Detached house | 96 (59.3) | 5 (50.0) | 91 (60.3) | 1 (20.0) | 95 (60.5) | 24 (54.5) | 72 (61.5) | 20 (60.6) | 76 (58.9) | 31 (52.5) | 62 (65.3) | 19 (48.7) | 77 (62.6) |
| Duplex/triplex or Row house/town house | 15 (9.3) | 1 (10.0) | 14 (9.3) | 0 (0.0) | 15 (9.6) | 3 (6.8) | 12 (10.3) | 5 (15.2) | 10 (7.8) | 5 (8.5) | 9 (9.5) | 4 (10.3) | 11 (8.9) |
| Apartment | 20 (12.3) | 1 (10.0) | 18 (11.9) | 2 (40.0) | 18 (11.5) | 5 (11.4) | 14 (12.0) | 4 (12.1) | 16 (12.4) | 9 (15.3) | 7 (7.4) | 6 (15.4) | 14 (11.4) |
| Mobile home / trailer | 17 (10.5) | 1 (10.0) | 16 (10.6) | 1 (20.0) | 16 (10.2) | 8 (18.2) | 9 (7.7) | 0 (0.0) | 17 (13.2) | 8 (13.6) | 9 (9.5) | 4 (10.3) | 13 (10.6) |
| Other type of residence | 13 (8.0) | 2 (20.0) | 11 (7.3) | 1 (20.0) | 12 (7.6) | 4 (9.1) | 9 (7.7) | 3 (9.1) | 10 (7.8) | 5 (8.5) | 8 (8.4) | 5 (12.8) | 8 (6.5) |
| Missing | 1 (0.6) | 0 (0.0) | 1 (0.7) | 0 (0.0) | 1 (0.6) | 0 (0.0) | 1 (0.9) | 1 (3.0) | 0 (0.0) | 1 (1.7) | 0 (0.0) | 1 (2.6) | 0 (0.0) |
| Urbanicity/Rurality of current residence |  |  |  |  |  |  |  |  |  |  |  |  |  |
| Urban | 32 (19.8) | 1 (10.0) | 31 (20.5) | 2 (40.0) | 30 (19.1) | 10 (22.7) | 22 (18.8) | 5 (15.2) | 27 (20.9) | 13 (22.0) | 15 (15.8) | 10 (25.6) | 22 (17.9) |
| Suburban | 21 (13.0) | 0 (0.0) | 21 (13.9) | 0 (0.0) | 21 (13.4) | 7 (15.9) | 14 (12.0) | 4 (12.1) | 17 (13.2) | 12 (20.3) | 9 (9.5) | 4 (10.3) | 17 (13.8) |
| Small town | 45 (27.8) | 4 (40.0) | 41 (27.2) | 1 (20.0) | 44 (28.0) | 12 (27.3) | 33 (28.2) | 13 (39.4) | 32 (24.8) | 14 (23.7) | 31 (32.6) | 11 (28.2) | 34 (27.6) |
| Rural | 49 (30.2) | 5 (50.0) | 44 (29.1) | 1 (20.0) | 48 (30.6) | 12 (27.3) | 37 (31.6) | 11 (33.3) | 38 (29.5) | 14 (23.7) | 34 (35.8) | 12 (30.8) | 37 (30.1) |
| Other residence location | 3 (1.9) | 0 (0.0) | 3 (2.0) | 0 (0.0) | 3 (1.9) | 0 (0.0) | 3 (2.6) | 0 (0.0) | 3 (2.3) | 1 (1.7) | 2 (2.1) | 0 (0.0) | 3 (2.4) |
| Missing | 12 (7.4) | 0 (0.0) | 11 (7.3) | 1 (20.0) | 11 (7.0) | 3 (6.8) | 8 (6.8) | 0 (0.0) | 12 (9.3) | 5 (8.5) | 4 (4.2) | 2 (5.1) | 10 (8.1) |
| Duration of residency (months) | 190.4 ± 178.9 | 264.7 ± 295.8 | 185.3 ± 168.3 | 54.5 ± 24.5 | 194.0 ± 179.8 | 215.6 ± 185.5 | 180.4 ± 176.0 | 186.7 ± 169.4 | 191.4 ± 181.9 | 184.1 ± 158.8 | 203.4 ± 194.1 | 207.7 ± 190.0 | 184.6 ± 175.5 |
| ***Health behaviors and clinical characteristics*** |  |  |  |  |  |  |  |  |  |  |  |  |  |
| Current smoking |  |  |  |  |  |  |  |  |  |  |  |  |  |
| Yes | 43 (26.5) | 2 (20.0) | 40 (26.5) | 4 (80.0) | 39 (24.8) | 11 (25.0) | 31 (26.5) | 7 (21.2) | 36 (27.9) | 15 (25.4) | 25 (26.3) | 11 (28.2) | 32 (26.0) |
| No | 118 (72.8) | 8 (80.0) | 110 (72.8) | 1 (20.0) | 117 (74.5) | 33 (75.0) | 85 (72.6) | 25 (75.8) | 93 (72.1) | 44 (74.6) | 69 (72.6) | 28 (71.8) | 90 (73.2) |
| Missing | 1 (0.6) | 0 (0.0) | 1 (0.7) | 0 (0.0) | 1 (0.6) | 0 (0.0) | 1 (0.9) | 1 (3.0) | 0 (0.0) | 0 (0.0) | 1 (1.1) | 0 (0.0) | 1 (0.8) |
| Current alcohol use |  |  |  |  |  |  |  |  |  |  |  |  |  |
| Yes | 75 (46.3) | 5 (50.0) | 69 (45.7) | 2 (40.0) | 73 (46.5) | 19 (43.2) | 55 (47.0) | 18 (54.5) | 57 (44.2) | 27 (45.8) | 46 (48.4) | 17 (43.6) | 58 (47.2) |
| No | 68 (42.0) | 3 (30.0) | 65 (43.0) | 3 (60.0) | 65 (41.4) | 22 (50.0) | 46 (39.3) | 10 (30.3) | 58 (45.0) | 24 (40.7) | 41 (43.2) | 18 (46.2) | 50 (40.7) |
| Missing | 19 (11.7) | 2 (20.0) | 17 (11.3) | 0 (0.0) | 19 (12.1) | 3 (6.8) | 16 (13.7) | 5 (15.2) | 14 (10.9) | 8 (13.6) | 8 (8.4) | 4 (10.3) | 15 (12.2) |
| Body Mass Index (BMI, kg/m<sup>2</sup>) |  |  |  |  |  |  |  |  |  |  |  |  |  |
| Underweight (<18.5 kg/m<sup>2</sup>) | 4 (2.5) | 0 (0.0) | 4 (2.6) | 0 (0.0) | 4 (2.5) | 1 (2.3) | 3 (2.6) | 1 (3.0) | 3 (2.3) | 0 (0.0) | 4 (4.2) | 0 (0.0) | 4 (3.3) |
| Recommended weight (18.5 - < 25 kg/m<sup>2</sup>) | 36 (22.2) | 0 (0.0) | 36 (23.8) | 0 (0.0) | 36 (22.9) | 14 (31.8) | 22 (18.8) | 6 (18.2) | 30 (23.3) | 12 (20.3) | 22 (23.2) | 10 (25.6) | 26 (21.1) |
| Overweight (25 - < 30 kg/m<sup>2</sup>) | 46 (28.4) | 3 (30.0) | 43 (28.5) | 1 (20.0) | 45 (28.7) | 12 (27.3) | 34 (29.1) | 14 (42.4) | 32 (24.8) | 21 (35.6) | 24 (25.3) | 13 (33.3) | 33 (26.8) |
| Obesity (≥ 30 kg/m<sup>2</sup>) | 73 (45.1) | 6 (60.0) | 66 (43.7) | 4 (80.0) | 69 (43.9) | 16 (36.4) | 56 (47.9) | 12 (36.4) | 61 (47.3) | 25 (42.4) | 44 (46.3) | 15 (38.5) | 58 (47.2) |
| Missing | 3 (1.9) | 1 (10.0) | 2 (1.3) | 0 (0.0) | 3 (1.9) | 1 (2.3) | 2 (1.7) | 0 (0.0) | 3 (2.3) | 1 (1.7) | 1 (1.1) | 1 (2.6) | 2 (1.6) |
| Sleep medication use |  |  |  |  |  |  |  |  |  |  |  |  |  |
| Yes | 17 (10.5) | 1 (10.0) | 16 (10.6) | 0 (0.0) | 17 (10.8) | 4 (9.1) | 13 (11.1) | 7 (21.2) | 10 (7.8) | 9 (15.3) | 8 (8.4) | 5 (12.8) | 12 (9.8) |
| No | 139 (85.8) | 7 (70.0) | 132 (87.4) | 3 (60.0) | 136 (86.6) | 39 (88.6) | 100 (85.5) | 25 (75.8) | 114 (88.4) | 49 (83.1) | 82 (86.3) | 32 (82.1) | 107 (87.0) |
| Missing | 6 (3.7) | 2 (20.0) | 3 (2.0) | 2 (40.0) | 4 (2.5) | 1 (2.3) | 4 (3.4) | 1 (3.0) | 5 (3.9) | 1 (1.7) | 5 (5.3) | 2 (5.1) | 4 (3.3) |
| Physical activity<sup>9</sup> |  |  |  |  |  |  |  |  |  |  |  |  |  |
| Met physical activity guidelines | 11 (6.8) | 0 (0.0) | 11 (7.3) | 0 (0.0) | 11 (7.0) | 2 (4.5) | 9 (7.7) | 1 (3.0) | 10 (7.8) | 5 (8.5) | 5 (5.3) | 1 (2.6) | 10 (8.1) |
| Some physical activity | 108 (66.7) | 9 (90.0) | 99 (65.6) | 2 (40.0) | 106 (67.5) | 33 (75.0) | 75 (64.1) | 22 (66.7) | 86 (66.7) | 42 (71.2) | 62 (65.3) | 31 (79.5) | 77 (62.6) |
| No physical activity | 40 (24.7) | 0 (0.0) | 40 (26.5) | 2 (40.0) | 38 (24.2) | 8 (18.2) | 32 (27.4) | 10 (30.3) | 30 (23.3) | 11 (18.6) | 26 (27.4) | 6 (15.4) | 34 (27.6) |
| Missing | 3 (1.9) | 1 (10.0) | 1 (0.7) | 1 (20.0) | 2 (1.3) | 1 (2.3) | 1 (0.9) | 0 (0.0) | 3 (2.3) | 1 (1.7) | 2 (2.1) | 1 (2.6) | 2 (1.6) |
| ***Sleep health dimensions*** |  |  |  |  |  |  |  |  |  |  |  |  |  |
| Sleep duration |  |  |  |  |  |  |  |  |  |  |  |  |  |
| Short (< 7 hrs) | 77 (47.5) | 2 (20.0) | 74 (49.0) | 2 (40.0) | 75 (47.8) | 20 (45.5) | 56 (47.9) | 15 (45.5) | 62 (48.1) | 25 (42.4) | 48 (50.5) | 15 (38.5) | 62 (50.4) |
| Recommended (≥7 hrs) | 84 (51.9) | 8 (80.0) | 76 (50.3) | 3 (60.0) | 81 (51.6) | 23 (52.3) | 61 (52.1) | 18 (54.5) | 66 (51.2) | 33 (55.9) | 47 (49.5) | 23 (59.0) | 61 (49.6) |
| Missing | 1 (0.6) | 0 (0.0) | 1 (0.7) | 0 (0.0) | 1 (0.6) | 1 (2.3) | 0 (0.0) | 0 (0.0) | 1 (0.8) | 1 (1.7) | 0 (0.0) | 1 (2.6) | 0 (0.0) |
| Long sleep onset latency |  |  |  |  |  |  |  |  |  |  |  |  |  |
| Yes | 69 (42.6) | 5 (50.0) | 63 (41.7) | 3 (60.0) | 66 (42.0) | 19 (43.2) | 49 (41.9) | 12 (36.4) | 57 (44.2) | 22 (37.3) | 42 (44.2) | 17 (43.6) | 52 (42.3) |
| No | 92 (56.8) | 5 (50.0) | 87 (57.6) | 2 (40.0) | 90 (57.3) | 24 (54.5) | 68 (58.1) | 21 (63.6) | 71 (55.0) | 36 (61.0) | 53 (55.8) | 21 (53.8) | 71 (57.7) |
| Missing | 1 (0.6) | 0 (0.0) | 1 (0.7) | 0 (0.0) | 1 (0.6) | 1 (2.3) | 0 (0.0) | 0 (0.0) | 1 (0.8) | 1 (1.7) | 0 (0.0) | 1 (2.6) | 0 (0.0) |
| Sleep maintenance difficulty |  |  |  |  |  |  |  |  |  |  |  |  |  |
| Yes | 56 (34.6) | 2 (20.0) | 53 (35.1) | 1 (20.0) | 55 (35.0) | 15 (34.1) | 40 (34.2) | 9 (27.3) | 47 (36.4) | 20 (33.9) | 34 (35.8) | 11 (28.2) | 45 (36.6) |
| No | 98 (60.5) | 8 (80.0) | 90 (59.6) | 2 (40.0) | 96 (61.1) | 26 (59.1) | 72 (61.5) | 24 (72.7) | 74 (57.4) | 37 (62.7) | 56 (58.9) | 26 (66.7) | 72 (58.5) |
| Missing | 8 (4.9) | 0 (0.0) | 8 (5.3) | 2 (40.0) | 6 (3.8) | 3 (6.8) | 5 (4.3) | 0 (0.0) | 8 (6.2) | 2 (3.4) | 5 (5.3) | 2 (5.1) | 6 (4.9) |
| Daytime dysfunction |  |  |  |  |  |  |  |  |  |  |  |  |  |
| Yes | 2 (1.2) | 0 (0.0) | 2 (1.3) | 0 (0.0) | 2 (1.3) | 2 (4.5) | 0 (0.0) | 0 (0.0) | 2 (1.6) | 2 (3.4) | 0 (0.0) | 2 (5.1) | 0 (0.0) |
| No | 155 (95.7) | 9 (90.0) | 145 (96.0) | 4 (80.0) | 151 (96.2) | 38 (86.4) | 116 (99.1) | 32 (97.0) | 123 (95.3) | 55 (93.2) | 92 (96.8) | 34 (87.2) | 121 (98.4) |
| Missing | 5 (3.1) | 1 (10.0) | 4 (2.6) | 1 (20.0) | 4 (2.5) | 4 (9.1) | 1 (0.9) | 1 (3.0) | 4 (3.1) | 2 (3.4) | 3 (3.2) | 3 (7.7) | 2 (1.6) |
| Diagnosed insomnia |  |  |  |  |  |  |  |  |  |  |  |  |  |
| Yes | 9 (5.6) | 0 (0.0) | 9 (6.0) | 0 (0.0) | 9 (5.7) | 3 (6.8) | 6 (5.1) | 3 (9.1) | 6 (4.7) | 4 (6.8) | 5 (5.3) | 3 (7.7) | 6 (4.9) |
| No | 152 (93.8) | 10 (100.0) | 141 (93.4) | 5 (100.0) | 147 (93.6) | 40 (90.9) | 111 (94.9) | 30 (90.9) | 122 (94.6) | 54 (91.5) | 90 (94.7) | 35 (89.7) | 117 (95.1) |
| Missing | 1 (0.6) | 0 (0.0) | 1 (0.7) | 0 (0.0) | 1 (0.6) | 1 (2.3) | 0 (0.0) | 0 (0.0) | 1 (0.8) | 1 (1.7) | 0 (0.0) | 1 (2.6) | 0 (0.0) |
| Diagnosed sleep apnea |  |  |  |  |  |  |  |  |  |  |  |  |  |
| Yes | 35 (21.6) | 1 (10.0) | 34 (22.5) | 1 (20.0) | 34 (21.7) | 11 (25.0) | 24 (20.5) | 6 (18.2) | 29 (22.5) | 16 (27.1) | 17 (17.9) | 10 (25.6) | 25 (20.3) |
| No | 126 (77.8) | 9 (90.0) | 116 (76.8) | 4 (80.0) | 122 (77.7) | 32 (72.7) | 93 (79.5) | 27 (81.8) | 99 (76.7) | 42 (71.2) | 78 (82.1) | 28 (71.8) | 98 (79.7) |
| Missing | 1 (0.6) | 0 (0.0) | 1 (0.7) | 0 (0.0) | 1 (0.6) | 1 (2.3) | 0 (0.0) | 0 (0.0) | 1 (0.8) | 1 (1.7) | 0 (0.0) | 1 (2.6) | 0 (0.0) |
| Cumulative poor sleep score<sup>10</sup> |  |  |  |  |  |  |  |  |  |  |  |  |  |
| High | 37 (22.8) | 2 (20.0) | 34 (22.5) | 1 (20.0) | 36 (22.9) | 8 (18.2) | 28 (23.9) | 7 (21.2) | 30 (23.3) | 14 (23.7) | 21 (22.1) | 6 (15.4) | 31 (25.2) |
| Low | 124 (76.5) | 8 (80.0) | 116 (76.8) | 4 (80.0) | 120 (76.4) | 35 (79.5) | 89 (76.1) | 26 (78.8) | 98 (76.0) | 44 (74.6) | 74 (77.9) | 32 (82.1) | 92 (74.8) |
| Missing | 1 (0.6) | 0 (0.0) | 1 (0.7) | 0 (0.0) | 1 (0.6) | 1 (2.3) | 0 (0.0) | 0 (0.0) | 1 (0.8) | 1 (1.7) | 0 (0.0) | 1 (2.6) | 0 (0.0) |
| Latent class of multidimensional sleep<sup>11,12</sup> |  |  |  |  |  |  |  |  |  |  |  |  |  |
| Favorable | 118 (67.16) | 9 (80.1) | 109 (66.7) | 3 (59.5) | 115 (67.4) | 35 (69.5) | 84 (66.8) | 25 (66.2) | 93 (67.4) | 42 (63.8) | 71 (69.7) | 30 (66.9) | 88 (67.3) |
| Poor sleep | 58 (32.84) | 2 (19.9) | 55 (33.3) | 2 (40.5) | 56 (32.6) | 15 (30.5) | 42 (33.2) | 13 (33.8) | 45 (32.6) | 24 (36.2) | 31 (30.3) | 15 (33.1) | 43 (32.7) |
| **Some college/technical or vocational degree<sup>13</sup>** |  |  |  |  |  |  |  |  |  |  |  |  |  |
| **Characteristic** | **Total** | **Heating<sup>2</sup>** |  | **Cooling<sup>3</sup>** |  | **Moisture, mildew, or mold<sup>4</sup>** |  | **Renovations/repairs for anything other than moisture<sup>5</sup>** |  | **Pests<sup>6</sup>** |  | **Adverse housing conditions<sup>7</sup>** |  |
|  |  | **No** | **Yes** | **No** | **Yes** | **Yes** | **No** | **Yes** | **No** | **Yes** | **No** | **High** | **Low** |
| Total | 601 (21.6) | 45 (7.5) | 552 (92.5) | 15 (2.5) | 586 (97.5) | 246 (41.0) | 354 (59.0) | 167 (27.8) | 434 (72.2) | 255 (43.8) | 327 (56.2) | 220 (36.6) | 381 (63.4) |
| ***Sociodemographic characteristics*** |  |  |  |  |  |  |  |  |  |  |  |  |  |
| Age (years) | 55.7 ± 14.0 | 52.9 ± 13.9 | 55.9 ± 13.9 | 60.2 ± 16.8 | 55.6 ± 14.0 | 57.0 ± 13.2 | 54.7 ± 14.4 | 53.0 ± 13.7 | 56.7 ± 14.0 | 56.4 ± 14.3 | 56.0 ± 13.4 | 55.5 ± 14.2 | 55.8 ± 14.0 |
| Sex |  |  |  |  |  |  |  |  |  |  |  |  |  |
| Men | 173 (28.8) | 10 (22.2) | 162 (29.3) | 9 (60.0) | 164 (28.0) | 62 (25.2) | 111 (31.4) | 47 (28.1) | 126 (29.0) | 71 (27.8) | 98 (30.0) | 59 (26.8) | 114 (29.9) |
| Women | 427 (71.0) | 34 (75.6) | 390 (70.7) | 6 (40.0) | 421 (71.8) | 184 (74.8) | 242 (68.4) | 120 (71.9) | 307 (70.7) | 184 (72.2) | 228 (69.7) | 161 (73.2) | 266 (69.8) |
| Missing | 1 (0.2) | 1 (2.2) | 0 (0.0) | 0 (0.0) | 1 (0.2) | 0 (0.0) | 1 (0.3) | 0 (0.0) | 1 (0.2) | 0 (0.0) | 1 (0.3) | 0 (0.0) | 1 (0.3) |
| Race and ethnicity |  |  |  |  |  |  |  |  |  |  |  |  |  |
| Hispanic or Latino | 22 (3.7) | 3 (6.7) | 18 (3.3) | 2 (13.3) | 20 (3.4) | 4 (1.6) | 18 (5.1) | 9 (5.4) | 13 (3.0) | 12 (4.7) | 9 (2.8) | 8 (3.6) | 14 (3.7) |
| Non-Hispanic Black | 81 (13.5) | 10 (22.2) | 70 (12.7) | 1 (6.7) | 80 (13.7) | 37 (15.0) | 44 (12.4) | 19 (11.4) | 62 (14.3) | 37 (14.5) | 37 (11.3) | 31 (14.1) | 50 (13.1) |
| Non-Hispanic White | 477 (79.4) | 29 (64.4) | 446 (80.8) | 12 (80.0) | 465 (79.4) | 191 (77.6) | 285 (80.5) | 135 (80.8) | 342 (78.8) | 195 (76.5) | 272 (83.2) | 171 (77.7) | 306 (80.3) |
| Another race and ethnicity | 20 (3.3) | 3 (6.7) | 17 (3.1) | 0 (0.0) | 20 (3.4) | 13 (5.3) | 7 (2.0) | 4 (2.4) | 16 (3.7) | 10 (3.9) | 9 (2.8) | 9 (4.1) | 11 (2.9) |
| Missing | 1 (0.2) | 0 (0.0) | 1 (0.2) | 0 (0.0) | 1 (0.2) | 1 (0.4) | 0 (0.0) | 0 (0.0) | 1 (0.2) | 1 (0.4) | 0 (0.0) | 1 (0.5) | 0 (0.0) |
| Annual household income |  |  |  |  |  |  |  |  |  |  |  |  |  |
| <\$20,000 - \$49,999 | 258 (42.9) | 31 (68.9) | 225 (40.8) | 11 (73.3) | 247 (42.2) | 114 (46.3) | 143 (40.4) | 74 (44.3) | 184 (42.4) | 100 (39.2) | 144 (44.0) | 99 (45.0) | 159 (41.7) |
| \$50,0000 - \$79,999 | 180 (30.0) | 9 (20.0) | 170 (30.8) | 3 (20.0) | 177 (30.2) | 74 (30.1) | 106 (29.9) | 47 (28.1) | 133 (30.6) | 79 (31.0) | 99 (30.3) | 64 (29.1) | 116 (30.4) |
| ≥ \$80,000 | 152 (25.3) | 5 (11.1) | 146 (26.4) | 1 (6.7) | 151 (25.8) | 54 (22.0) | 98 (27.7) | 45 (26.9) | 107 (24.7) | 71 (27.8) | 78 (23.9) | 54 (24.5) | 98 (25.7) |
| Missing | 11 (1.8) | 0 (0.0) | 11 (2.0) | 0 (0.0) | 11 (1.9) | 4 (1.6) | 7 (2.0) | 1 (0.6) | 10 (2.3) | 5 (2.0) | 6 (1.8) | 3 (1.4) | 8 (2.1) |
| ***Residential characteristics*** |  |  |  |  |  |  |  |  |  |  |  |  |  |
| Type of current residence |  |  |  |  |  |  |  |  |  |  |  |  |  |
| Detached house | 446 (74.2) | 34 (75.6) | 410 (74.3) | 10 (66.7) | 436 (74.4) | 179 (72.8) | 267 (75.4) | 132 (79.0) | 314 (72.4) | 189 (74.1) | 248 (75.8) | 167 (75.9) | 279 (73.2) |
| Duplex/triplex or Row house/town house | 47 (7.8) | 2 (4.4) | 45 (8.2) | 1 (6.7) | 46 (7.8) | 15 (6.1) | 32 (9.0) | 6 (3.6) | 41 (9.4) | 21 (8.2) | 24 (7.3) | 11 (5.0) | 36 (9.4) |
| Apartment | 44 (7.3) | 3 (6.7) | 41 (7.4) | 1 (6.7) | 43 (7.3) | 21 (8.5) | 23 (6.5) | 14 (8.4) | 30 (6.9) | 24 (9.4) | 17 (5.2) | 19 (8.6) | 25 (6.6) |
| Mobile home / trailer | 36 (6.0) | 3 (6.7) | 33 (6.0) | 1 (6.7) | 35 (6.0) | 18 (7.3) | 18 (5.1) | 6 (3.6) | 30 (6.9) | 12 (4.7) | 23 (7.0) | 12 (5.5) | 24 (6.3) |
| Other type of residence | 25 (4.2) | 2 (4.4) | 23 (4.2) | 0 (0.0) | 25 (4.3) | 12 (4.9) | 13 (3.7) | 9 (5.4) | 16 (3.7) | 9 (3.5) | 12 (3.7) | 10 (4.5) | 15 (3.9) |
| Missing | 3 (0.5) | 1 (2.2) | 0 (0.0) | 2 (13.3) | 1 (0.2) | 1 (0.4) | 1 (0.3) | 0 (0.0) | 3 (0.7) | 0 (0.0) | 3 (0.9) | 1 (0.5) | 2 (0.5) |
| Urbanicity/Rurality of current residence |  |  |  |  |  |  |  |  |  |  |  |  |  |
| Urban | 114 (19.0) | 10 (22.2) | 104 (18.8) | 1 (6.7) | 113 (19.3) | 47 (19.1) | 67 (18.9) | 33 (19.8) | 81 (18.7) | 55 (21.6) | 54 (16.5) | 43 (19.5) | 71 (18.6) |
| Suburban | 142 (23.6) | 5 (11.1) | 136 (24.6) | 3 (20.0) | 139 (23.7) | 47 (19.1) | 95 (26.8) | 38 (22.8) | 104 (24.0) | 53 (20.8) | 84 (25.7) | 43 (19.5) | 99 (26.0) |
| Small town | 159 (26.5) | 12 (26.7) | 146 (26.4) | 4 (26.7) | 155 (26.5) | 75 (30.5) | 84 (23.7) | 46 (27.5) | 113 (26.0) | 84 (32.9) | 72 (22.0) | 67 (30.5) | 92 (24.1) |
| Rural | 168 (28.0) | 16 (35.6) | 152 (27.5) | 6 (40.0) | 162 (27.6) | 70 (28.5) | 98 (27.7) | 47 (28.1) | 121 (27.9) | 58 (22.7) | 108 (33.0) | 63 (28.6) | 105 (27.6) |
| Other residence location | 9 (1.5) | 0 (0.0) | 9 (1.6) | 0 (0.0) | 9 (1.5) | 2 (0.8) | 7 (2.0) | 0 (0.0) | 9 (2.1) | 4 (1.6) | 5 (1.5) | 1 (0.5) | 8 (2.1) |
| Missing | 9 (1.5) | 2 (4.4) | 5 (0.9) | 1 (6.7) | 8 (1.4) | 5 (2.0) | 3 (0.8) | 3 (1.8) | 6 (1.4) | 1 (0.4) | 4 (1.2) | 3 (1.4) | 6 (1.6) |
| Duration of residency (months) | 175.5 ± 145.8 | 182.0 ± 172.2 | 175.0 ± 143.8 | 148.9 ± 184.7 | 176.2 ± 144.8 | 195.6 ± 146.1 | 161.6 ± 144.1 | 154.1 ± 134.8 | 183.8 ± 149.1 | 179.4 ± 146.6 | 175.7 ± 142.8 | 187.6 ± 151.6 | 168.5 ± 142.0 |
| ***Health behaviors and clinical characteristics*** |  |  |  |  |  |  |  |  |  |  |  |  |  |
| Current smoking |  |  |  |  |  |  |  |  |  |  |  |  |  |
| Yes | 77 (12.8) | 5 (11.1) | 71 (12.9) | 0 (0.0) | 77 (13.1) | 33 (13.4) | 44 (12.4) | 24 (14.4) | 53 (12.2) | 22 (8.6) | 48 (14.7) | 25 (11.4) | 52 (13.6) |
| No | 518 (86.2) | 40 (88.9) | 475 (86.1) | 15 (100.0) | 503 (85.8) | 213 (86.6) | 304 (85.9) | 141 (84.4) | 377 (86.9) | 231 (90.6) | 275 (84.1) | 193 (87.7) | 325 (85.3) |
| Missing | 6 (1.0) | 0 (0.0) | 6 (1.1) | 0 (0.0) | 6 (1.0) | 0 (0.0) | 6 (1.7) | 2 (1.2) | 4 (0.9) | 2 (0.8) | 4 (1.2) | 2 (0.9) | 4 (1.0) |
| Current alcohol use |  |  |  |  |  |  |  |  |  |  |  |  |  |
| Yes | 364 (60.6) | 23 (51.1) | 338 (61.2) | 12 (80.0) | 352 (60.1) | 141 (57.3) | 222 (62.7) | 107 (64.1) | 257 (59.2) | 153 (60.0) | 198 (60.6) | 129 (58.6) | 235 (61.7) |
| No | 196 (32.6) | 19 (42.2) | 176 (31.9) | 3 (20.0) | 193 (32.9) | 88 (35.8) | 108 (30.5) | 51 (30.5) | 145 (33.4) | 85 (33.3) | 105 (32.1) | 77 (35.0) | 119 (31.2) |
| Missing | 41 (6.8) | 3 (6.7) | 38 (6.9) | 0 (0.0) | 41 (7.0) | 17 (6.9) | 24 (6.8) | 9 (5.4) | 32 (7.4) | 17 (6.7) | 24 (7.3) | 14 (6.4) | 27 (7.1) |
| Body Mass Index (BMI,kg/m<sup>2</sup>) |  |  |  |  |  |  |  |  |  |  |  |  |  |
| Underweight (<18.5 kg/m<sup>2</sup>) | 6 (1.0) | 0 (0.0) | 6 (1.1) | 0 (0.0) | 6 (1.0) | 0 (0.0) | 6 (1.7) | 4 (2.4) | 2 (0.5) | 2 (0.8) | 4 (1.2) | 2 (0.9) | 4 (1.0) |
| Recommended weight (18.5 - < 25 kg/m<sup>2</sup>) | 143 (23.8) | 6 (13.3) | 137 (24.8) | 0 (0.0) | 143 (24.4) | 59 (24.0) | 84 (23.7) | 45 (26.9) | 98 (22.6) | 51 (20.0) | 88 (26.9) | 46 (20.9) | 97 (25.5) |
| Overweight (25 - < 30 kg/m<sup>2</sup>) | 184 (30.6) | 12 (26.7) | 171 (31.0) | 7 (46.7) | 177 (30.2) | 71 (28.9) | 112 (31.6) | 54 (32.3) | 130 (30.0) | 83 (32.5) | 96 (29.4) | 67 (30.5) | 117 (30.7) |
| Obesity (≥ 30 kg/m<sup>2</sup>) | 259 (43.1) | 27 (60.0) | 229 (41.5) | 8 (53.3) | 251 (42.8) | 111 (45.1) | 148 (41.8) | 61 (36.5) | 198 (45.6) | 114 (44.7) | 136 (41.6) | 101 (45.9) | 158 (41.5) |
| Missing | 9 (1.5) | 0 (0.0) | 9 (1.6) | 0 (0.0) | 9 (1.5) | 5 (2.0) | 4 (1.1) | 3 (1.8) | 6 (1.4) | 5 (2.0) | 3 (0.9) | 4 (1.8) | 5 (1.3) |
| Sleep medication use |  |  |  |  |  |  |  |  |  |  |  |  |  |
| Yes | 102 (17.0) | 4 (8.9) | 97 (17.6) | 2 (13.3) | 100 (17.1) | 44 (17.9) | 58 (16.4) | 33 (19.8) | 69 (15.9) | 57 (22.4) | 44 (13.5) | 44 (20.0) | 58 (15.2) |
| No | 484 (80.5) | 39 (86.7) | 444 (80.4) | 12 (80.0) | 472 (80.5) | 196 (79.7) | 288 (81.4) | 131 (78.4) | 353 (81.3) | 194 (76.1) | 273 (83.5) | 171 (77.7) | 313 (82.2) |
| Missing | 15 (2.5) | 2 (4.4) | 11 (2.0) | 1 (6.7) | 14 (2.4) | 6 (2.4) | 8 (2.3) | 3 (1.8) | 12 (2.8) | 4 (1.6) | 10 (3.1) | 5 (2.3) | 10 (2.6) |
| Physical activity<sup>9</sup> |  |  |  |  |  |  |  |  |  |  |  |  |  |
| Met physical activity guidelines | 60 (10.0) | 6 (13.3) | 54 (9.8) | 3 (20.0) | 57 (9.7) | 15 (6.1) | 45 (12.7) | 24 (14.4) | 36 (8.3) | 19 (7.5) | 38 (11.6) | 18 (8.2) | 42 (11.0) |
| Some physical activity | 470 (78.2) | 31 (68.9) | 437 (79.2) | 10 (66.7) | 460 (78.5) | 203 (82.5) | 267 (75.4) | 131 (78.4) | 339 (78.1) | 211 (82.7) | 246 (75.2) | 182 (82.7) | 288 (75.6) |
| No physical activity | 64 (10.6) | 6 (13.3) | 58 (10.5) | 1 (6.7) | 63 (10.8) | 23 (9.3) | 41 (11.6) | 8 (4.8) | 56 (12.9) | 22 (8.6) | 39 (11.9) | 16 (7.3) | 48 (12.6) |
| Missing | 7 (1.2) | 2 (4.4) | 3 (0.5) | 1 (6.7) | 6 (1.0) | 5 (2.0) | 1 (0.3) | 4 (2.4) | 3 (0.7) | 3 (1.2) | 4 (1.2) | 4 (1.8) | 3 (0.8) |
| ***Sleep health dimensions*** |  |  |  |  |  |  |  |  |  |  |  |  |  |
| Sleep duration |  |  |  |  |  |  |  |  |  |  |  |  |  |
| Short (< 7 hrs) | 251 (41.8) | 17 (37.8) | 233 (42.2) | 4 (26.7) | 247 (42.2) | 106 (43.1) | 145 (41.0) | 62 (37.1) | 189 (43.5) | 110 (43.1) | 131 (40.1) | 87 (39.5) | 164 (43.0) |
| Recommended (≥7 hrs) | 344 (57.2) | 28 (62.2) | 315 (57.1) | 10 (66.7) | 334 (57.0) | 138 (56.1) | 206 (58.2) | 105 (62.9) | 239 (55.1) | 145 (56.9) | 191 (58.4) | 133 (60.5) | 211 (55.4) |
| Missing | 6 (1.0) | 0 (0.0) | 4 (0.7) | 1 (6.7) | 5 (0.9) | 2 (0.8) | 3 (0.8) | 0 (0.0) | 6 (1.4) | 0 (0.0) | 5 (1.5) | 0 (0.0) | 6 (1.6) |
| Long sleep onset latency |  |  |  |  |  |  |  |  |  |  |  |  |  |
| Yes | 222 (36.9) | 19 (42.2) | 201 (36.4) | 3 (20.0) | 219 (37.4) | 93 (37.8) | 129 (36.4) | 65 (38.9) | 157 (36.2) | 106 (41.6) | 108 (33.0) | 90 (40.9) | 132 (34.6) |
| No | 374 (62.2) | 26 (57.8) | 348 (63.0) | 11 (73.3) | 363 (61.9) | 151 (61.4) | 223 (63.0) | 102 (61.1) | 272 (62.7) | 149 (58.4) | 214 (65.4) | 130 (59.1) | 244 (64.0) |
| Missing | 5 (0.8) | 0 (0.0) | 3 (0.5) | 1 (6.7) | 4 (0.7) | 2 (0.8) | 2 (0.6) | 0 (0.0) | 5 (1.2) | 0 (0.0) | 5 (1.5) | 0 (0.0) | 5 (1.3) |
| Sleep maintenance difficulty |  |  |  |  |  |  |  |  |  |  |  |  |  |
| Yes | 219 (36.4) | 17 (37.8) | 201 (36.4) | 4 (26.7) | 215 (36.7) | 99 (40.2) | 120 (33.9) | 63 (37.7) | 156 (35.9) | 89 (34.9) | 124 (37.9) | 84 (38.2) | 135 (35.4) |
| No | 372 (61.9) | 26 (57.8) | 345 (62.5) | 10 (66.7) | 362 (61.8) | 141 (57.3) | 231 (65.3) | 103 (61.7) | 269 (62.0) | 164 (64.3) | 196 (59.9) | 132 (60.0) | 240 (63.0) |
| Missing | 10 (1.7) | 2 (4.4) | 6 (1.1) | 1 (6.7) | 9 (1.5) | 6 (2.4) | 3 (0.8) | 1 (0.6) | 9 (2.1) | 2 (0.8) | 7 (2.1) | 4 (1.8) | 6 (1.6) |
| Daytime dysfunction |  |  |  |  |  |  |  |  |  |  |  |  |  |
| Yes | 16 (2.7) | 0 (0.0) | 16 (2.9) | 0 (0.0) | 16 (2.7) | 11 (4.5) | 5 (1.4) | 6 (3.6) | 10 (2.3) | 6 (2.4) | 10 (3.1) | 6 (2.7) | 10 (2.6) |
| No | 571 (95.0) | 44 (97.8) | 525 (95.1) | 14 (93.3) | 557 (95.1) | 229 (93.1) | 342 (96.6) | 160 (95.8) | 411 (94.7) | 246 (96.5) | 307 (93.9) | 212 (96.4) | 359 (94.2) |
| Missing | 14 (2.3) | 1 (2.2) | 11 (2.0) | 1 (6.7) | 13 (2.2) | 6 (2.4) | 7 (2.0) | 1 (0.6) | 13 (3.0) | 3 (1.2) | 10 (3.1) | 2 (0.9) | 12 (3.1) |
| Diagnosed insomnia |  |  |  |  |  |  |  |  |  |  |  |  |  |
| Yes | 22 (3.7) | 2 (4.4) | 19 (3.4) | 0 (0.0) | 22 (3.8) | 12 (4.9) | 10 (2.8) | 6 (3.6) | 16 (3.7) | 12 (4.7) | 9 (2.8) | 13 (5.9) | 9 (2.4) |
| No | 572 (95.2) | 43 (95.6) | 528 (95.7) | 14 (93.3) | 558 (95.2) | 231 (93.9) | 341 (96.3) | 161 (96.4) | 411 (94.7) | 242 (94.9) | 312 (95.4) | 206 (93.6) | 366 (96.1) |
| Missing | 7 (1.2) | 0 (0.0) | 5 (0.9) | 1 (6.7) | 6 (1.0) | 3 (1.2) | 3 (0.8) | 0 (0.0) | 7 (1.6) | 1 (0.4) | 6 (1.8) | 1 (0.5) | 6 (1.6) |
| Diagnosed sleep apnea |  |  |  |  |  |  |  |  |  |  |  |  |  |
| Yes | 105 (17.5) | 11 (24.4) | 94 (17.0) | 5 (33.3) | 100 (17.1) | 44 (17.9) | 61 (17.2) | 28 (16.8) | 77 (17.7) | 48 (18.8) | 55 (16.8) | 37 (16.8) | 68 (17.8) |
| No | 489 (81.4) | 34 (75.6) | 453 (82.1) | 9 (60.0) | 480 (81.9) | 199 (80.9) | 290 (81.9) | 139 (83.2) | 350 (80.6) | 206 (80.8) | 266 (81.3) | 182 (82.7) | 307 (80.6) |
| Missing | 7 (1.2) | 0 (0.0) | 5 (0.9) | 1 (6.7) | 6 (1.0) | 3 (1.2) | 3 (0.8) | 0 (0.0) | 7 (1.6) | 1 (0.4) | 6 (1.8) | 1 (0.5) | 6 (1.6) |
| Cumulative poor sleep score<sup>10</sup> |  |  |  |  |  |  |  |  |  |  |  |  |  |
| High | 109 (18.1) | 8 (17.8) | 100 (18.1) | 1 (6.7) | 108 (18.4) | 51 (20.7) | 58 (16.4) | 32 (19.2) | 77 (17.7) | 54 (21.2) | 54 (16.5) | 44 (20.0) | 65 (17.1) |
| Low | 487 (81.0) | 37 (82.2) | 449 (81.3) | 13 (86.7) | 474 (80.9) | 193 (78.5) | 294 (83.1) | 135 (80.8) | 352 (81.1) | 201 (78.8) | 268 (82.0) | 176 (80.0) | 311 (81.6) |
| Missing | 5 (0.8) | 0 (0.0) | 3 (0.5) | 1 (6.7) | 4 (0.7) | 2 (0.8) | 2 (0.6) | 0 (0.0) | 5 (1.2) | 0 (0.0) | 5 (1.5) | 0 (0.0) | 5 (1.3) |
| Latent class of multidimensional sleep<sup>11,12</sup> |  |  |  |  |  |  |  |  |  |  |  |  |  |
| Favorable sleep | 403 (62.24) | 32 (65.4) | 370 (62.2) | 11 (71.4) | 392 (62.0) | 159 (59.4) | 244 (64.2) | 115 (62.4) | 287 (62.2) | 163 (58.5) | 229 (65.7) | 147 (60.3) | 256 (63.4) |
| Poor sleep | 244 (37.76) | 17 (34.6) | 225 (37.8) | 4 (28.6) | 240 (38.0) | 109 (40.6) | 136 (35.8) | 70 (37.6) | 175 (37.8) | 115 (41.5) | 120 (34.3) | 97 (39.7) | 148 (36.6) |
| **Bachelor's degree or higher<sup>14</sup>** |  |  |  |  |  |  |  |  |  |  |  |  |  |
| **Characteristic** | **Total** | **Heating<sup>2</sup>** |  | **Cooling<sup>3</sup>** |  | **Moisture, mildew, or mold<sup>4</sup>** |  | **Renovations/repairs for anything other than moisture<sup>5</sup>** |  | **Pests<sup>6</sup>** |  | **Adverse housing conditions<sup>7</sup>** |  |
|  |  | **No** | **Yes** | **No** | **Yes** | **Yes** | **No** | **Yes** | **No** | **Yes** | **No** | **High** | **Low** |
| Total | 2,023 (72.6) | 135 (6.7) | 1,885 (93.3) | 93 (4.6) | 1,930 (95.4) | 916 (45.3) | 1,107 (54.7) | 605 (29.9) | 1,418 (70.1) | 832 (43.1) | 1,098 (56.9) | 793 (39.2) | 1,230 (60.8) |
| ***Sociodemographic characteristics*** |  |  |  |  |  |  |  |  |  |  |  |  |  |
| Age (years) | 53.1 ± 14.4 | 46.5 ± 14.9 | 53.6 ± 14.3 | 48.4 ± 15.2 | 53.3 ± 14.4 | 54.2 ± 14.1 | 52.2 ± 14.7 | 49.8 ± 14.0 | 54.5 ± 14.4 | 53.6 ± 14.0 | 53.6 ± 14.4 | 52.6 ± 14.3 | 53.5 ± 14.5 |
| Sex |  |  |  |  |  |  |  |  |  |  |  |  |  |
| Men | 625 (30.9) | 45 (33.3) | 579 (30.7) | 32 (34.4) | 593 (30.7) | 269 (29.4) | 356 (32.2) | 180 (29.8) | 445 (31.4) | 245 (29.4) | 357 (32.5) | 238 (30.0) | 387 (31.5) |
| Women | 1,395 (69.0) | 89 (65.9) | 1,304 (69.2) | 61 (65.6) | 1,334 (69.1) | 644 (70.3) | 751 (67.8) | 425 (70.2) | 970 (68.4) | 587 (70.6) | 738 (67.2) | 554 (69.9) | 841 (68.4) |
| Missing | 3 (0.1) | 1 (0.7) | 2 (0.1) | 0 (0.0) | 3 (0.2) | 3 (0.3) | 0 (0.0) | 0 (0.0) | 3 (0.2) | 0 (0.0) | 3 (0.3) | 1 (0.1) | 2 (0.2) |
| Race and ethnicity |  |  |  |  |  |  |  |  |  |  |  |  |  |
| Hispanic or Latino | 58 (2.9) | 4 (3.0) | 54 (2.9) | 1 (1.1) | 57 (3.0) | 20 (2.2) | 38 (3.4) | 18 (3.0) | 40 (2.8) | 26 (3.1) | 27 (2.5) | 19 (2.4) | 39 (3.2) |
| Non-Hispanic Black | 142 (7.0) | 3 (2.2) | 139 (7.4) | 3 (3.2) | 139 (7.2) | 59 (6.4) | 83 (7.5) | 37 (6.1) | 105 (7.4) | 62 (7.5) | 72 (6.6) | 52 (6.6) | 90 (7.3) |
| Non-Hispanic White | 1,700 (84.0) | 116 (85.9) | 1,581 (83.9) | 80 (86.0) | 1,620 (83.9) | 785 (85.7) | 915 (82.7) | 511 (84.5) | 1,189 (83.9) | 705 (84.7) | 928 (84.5) | 676 (85.2) | 1,024 (83.3) |
| Another race and ethnicity | 122 (6.0) | 12 (8.9) | 110 (5.8) | 9 (9.7) | 113 (5.9) | 51 (5.6) | 71 (6.4) | 39 (6.4) | 83 (5.9) | 39 (4.7) | 70 (6.4) | 46 (5.8) | 76 (6.2) |
| Missing | 1 (0.0) | 0 (0.0) | 1 (0.1) | 0 (0.0) | 1 (0.1) | 1 (0.1) | 0 (0.0) | 0 (0.0) | 1 (0.1) | 0 (0.0) | 1 (0.1) | 0 (0.0) | 1 (0.1) |
| Annual household income |  |  |  |  |  |  |  |  |  |  |  |  |  |
| <\$20,000 - \$49,999 | 433 (21.4) | 47 (34.8) | 386 (20.5) | 35 (37.6) | 398 (20.6) | 209 (22.8) | 224 (20.2) | 110 (18.2) | 323 (22.8) | 137 (16.5) | 260 (23.7) | 158 (19.9) | 275 (22.4) |
| \$50,0000 - \$79,999 | 537 (26.5) | 29 (21.5) | 507 (26.9) | 18 (19.4) | 519 (26.9) | 232 (25.3) | 305 (27.6) | 173 (28.6) | 364 (25.7) | 213 (25.6) | 292 (26.6) | 200 (25.2) | 337 (27.4) |
| ≥ \$80,000 | 1,022 (50.5) | 58 (43.0) | 962 (51.0) | 38 (40.9) | 984 (51.0) | 465 (50.8) | 557 (50.3) | 317 (52.4) | 705 (49.7) | 471 (56.6) | 528 (48.1) | 429 (54.1) | 593 (48.2) |
| Missing | 31 (1.5) | 1 (0.7) | 30 (1.6) | 2 (2.2) | 29 (1.5) | 10 (1.1) | 21 (1.9) | 5 (0.8) | 26 (1.8) | 11 (1.3) | 18 (1.6) | 6 (0.8) | 25 (2.0) |
| ***Residential characteristics*** |  |  |  |  |  |  |  |  |  |  |  |  |  |
| Type of current residence |  |  |  |  |  |  |  |  |  |  |  |  |  |
| Detached house | 1,567 (77.5) | 74 (54.8) | 1,491 (79.1) | 60 (64.5) | 1,507 (78.1) | 728 (79.5) | 839 (75.8) | 488 (80.7) | 1,079 (76.1) | 692 (83.2) | 842 (76.7) | 641 (80.8) | 926 (75.3) |
| Duplex/triplex or Row house/town house | 200 (9.9) | 16 (11.9) | 184 (9.8) | 9 (9.7) | 191 (9.9) | 83 (9.1) | 117 (10.6) | 50 (8.3) | 150 (10.6) | 70 (8.4) | 118 (10.7) | 60 (7.6) | 140 (11.4) |
| Apartment | 193 (9.5) | 42 (31.1) | 151 (8.0) | 18 (19.4) | 175 (9.1) | 80 (8.7) | 113 (10.2) | 52 (8.6) | 141 (9.9) | 49 (5.9) | 101 (9.2) | 74 (9.3) | 119 (9.7) |
| Mobile home / trailer | 23 (1.1) | 0 (0.0) | 23 (1.2) | 0 (0.0) | 23 (1.2) | 9 (1.0) | 14 (1.3) | 1 (0.2) | 22 (1.6) | 7 (0.8) | 16 (1.5) | 2 (0.3) | 21 (1.7) |
| Other type of residence | 37 (1.8) | 3 (2.2) | 34 (1.8) | 6 (6.5) | 31 (1.6) | 16 (1.7) | 21 (1.9) | 12 (2.0) | 25 (1.8) | 14 (1.7) | 19 (1.7) | 16 (2.0) | 21 (1.7) |
| Missing | 3 (0.1) | 0 (0.0) | 2 (0.1) | 0 (0.0) | 3 (0.2) | 0 (0.0) | 3 (0.3) | 2 (0.3) | 1 (0.1) | 0 (0.0) | 2 (0.2) | 0 (0.0) | 3 (0.2) |
| Urbanicity/Rurality of current residence |  |  |  |  |  |  |  |  |  |  |  |  |  |
| Urban | 470 (23.2) | 59 (43.7) | 411 (21.8) | 33 (35.5) | 437 (22.6) | 210 (22.9) | 260 (23.5) | 149 (24.6) | 321 (22.6) | 205 (24.6) | 236 (21.5) | 199 (25.1) | 271 (22.0) |
| Suburban | 806 (39.8) | 20 (14.8) | 785 (41.6) | 15 (16.1) | 791 (41.0) | 367 (40.1) | 439 (39.7) | 230 (38.0) | 576 (40.6) | 333 (40.0) | 432 (39.3) | 293 (36.9) | 513 (41.7) |
| Small town | 406 (20.1) | 25 (18.5) | 380 (20.2) | 22 (23.7) | 384 (19.9) | 179 (19.5) | 227 (20.5) | 121 (20.0) | 285 (20.1) | 170 (20.4) | 221 (20.1) | 165 (20.8) | 241 (19.6) |
| Rural | 309 (15.3) | 29 (21.5) | 280 (14.9) | 20 (21.5) | 289 (15.0) | 145 (15.8) | 164 (14.8) | 98 (16.2) | 211 (14.9) | 111 (13.3) | 191 (17.4) | 125 (15.8) | 184 (15.0) |
| Other residence location | 21 (1.0) | 2 (1.5) | 19 (1.0) | 3 (3.2) | 18 (0.9) | 12 (1.3) | 9 (0.8) | 4 (0.7) | 17 (1.2) | 9 (1.1) | 11 (1.0) | 8 (1.0) | 13 (1.1) |
| Missing | 11 (0.5) | 0 (0.0) | 10 (0.5) | 0 (0.0) | 11 (0.6) | 3 (0.3) | 8 (0.7) | 3 (0.5) | 8 (0.6) | 4 (0.5) | 7 (0.6) | 3 (0.4) | 8 (0.7) |
| Duration of residency (months) | 144.1 ± 133.2 | 108.7 ± 138.9 | 146.6 ± 132.5 | 118.3 ± 148.1 | 145.3 ± 132.3 | 170.8 ± 137.0 | 122.0 ± 125.8 | 119.2 ± 123.0 | 154.8 ± 136.0 | 157.9 ± 133.1 | 142.5 ± 133.6 | 156.2 ± 137.0 | 136.2 ± 130.1 |
| ***Health behaviors and clinical characteristics*** |  |  |  |  |  |  |  |  |  |  |  |  |  |
| Current smoking |  |  |  |  |  |  |  |  |  |  |  |  |  |
| Yes | 77 (3.8) | 11 (8.1) | 66 (3.5) | 4 (4.3) | 73 (3.8) | 33 (3.6) | 44 (4.0) | 28 (4.6) | 49 (3.5) | 28 (3.4) | 45 (4.1) | 30 (3.8) | 47 (3.8) |
| No | 1,941 (95.9) | 123 (91.1) | 1,815 (96.3) | 88 (94.6) | 1,853 (96.0) | 880 (96.1) | 1,061 (95.8) | 575 (95.0) | 1,366 (96.3) | 801 (96.3) | 1,051 (95.7) | 759 (95.7) | 1,182 (96.1) |
| Missing | 5 (0.2) | 1 (0.7) | 4 (0.2) | 1 (1.1) | 4 (0.2) | 3 (0.3) | 2 (0.2) | 2 (0.3) | 3 (0.2) | 3 (0.4) | 2 (0.2) | 4 (0.5) | 1 (0.1) |
| Current alcohol use |  |  |  |  |  |  |  |  |  |  |  |  |  |
| Yes | 1,455 (71.9) | 103 (76.3) | 1,351 (71.7) | 69 (74.2) | 1,386 (71.8) | 639 (69.8) | 816 (73.7) | 439 (72.6) | 1,016 (71.7) | 599 (72.0) | 784 (71.4) | 558 (70.4) | 897 (72.9) |
| No | 459 (22.7) | 26 (19.3) | 431 (22.9) | 19 (20.4) | 440 (22.8) | 226 (24.7) | 233 (21.0) | 129 (21.3) | 330 (23.3) | 190 (22.8) | 255 (23.2) | 189 (23.8) | 270 (22.0) |
| Missing | 109 (5.4) | 6 (4.4) | 103 (5.5) | 5 (5.4) | 104 (5.4) | 51 (5.6) | 58 (5.2) | 37 (6.1) | 72 (5.1) | 43 (5.2) | 59 (5.4) | 46 (5.8) | 63 (5.1) |
| Body Mass Index (BMI, kg/m<sup>2</sup>) |  |  |  |  |  |  |  |  |  |  |  |  |  |
| Underweight (<18.5 kg/m<sup>2</sup>) | 33 (1.6) | 5 (3.7) | 28 (1.5) | 2 (2.2) | 31 (1.6) | 18 (2.0) | 15 (1.4) | 8 (1.3) | 25 (1.8) | 12 (1.4) | 20 (1.8) | 15 (1.9) | 18 (1.5) |
| Recommended weight (18.5 - < 25 kg/m<sup>2</sup>) | 853 (42.2) | 66 (48.9) | 787 (41.8) | 55 (59.1) | 798 (41.3) | 378 (41.3) | 475 (42.9) | 273 (45.1) | 580 (40.9) | 335 (40.3) | 476 (43.4) | 335 (42.2) | 518 (42.1) |
| Overweight (25 - < 30 kg/m<sup>2</sup>) | 627 (31.0) | 42 (31.1) | 583 (30.9) | 23 (24.7) | 604 (31.3) | 272 (29.7) | 355 (32.1) | 194 (32.1) | 433 (30.5) | 254 (30.5) | 344 (31.3) | 244 (30.8) | 383 (31.1) |
| Obesity (≥ 30 kg/m<sup>2</sup>) | 500 (24.7) | 19 (14.1) | 480 (25.5) | 9 (9.7) | 491 (25.4) | 241 (26.3) | 259 (23.4) | 130 (21.5) | 370 (26.1) | 229 (27.5) | 250 (22.8) | 193 (24.3) | 307 (25.0) |
| Missing | 10 (0.5) | 3 (2.2) | 7 (0.4) | 4 (4.3) | 6 (0.3) | 7 (0.8) | 3 (0.3) | 0 (0.0) | 10 (0.7) | 2 (0.2) | 8 (0.7) | 6 (0.8) | 4 (0.3) |
| Sleep medication use |  |  |  |  |  |  |  |  |  |  |  |  |  |
| Yes | 215 (10.6) | 8 (5.9) | 207 (11.0) | 6 (6.5) | 209 (10.8) | 106 (11.6) | 109 (9.8) | 71 (11.7) | 144 (10.2) | 103 (12.4) | 105 (9.6) | 92 (11.6) | 123 (10.0) |
| No | 1,788 (88.4) | 127 (94.1) | 1,658 (88.0) | 85 (91.4) | 1,703 (88.2) | 801 (87.4) | 987 (89.2) | 530 (87.6) | 1,258 (88.7) | 722 (86.8) | 980 (89.3) | 694 (87.5) | 1,094 (88.9) |
| Missing | 20 (1.0) | 0 (0.0) | 20 (1.1) | 2 (2.2) | 18 (0.9) | 9 (1.0) | 11 (1.0) | 4 (0.7) | 16 (1.1) | 7 (0.8) | 13 (1.2) | 7 (0.9) | 13 (1.1) |
| Physical activity<sup>9</sup> |  |  |  |  |  |  |  |  |  |  |  |  |  |
| Met physical activity guidelines | 360 (17.8) | 29 (21.5) | 330 (17.5) | 26 (28.0) | 334 (17.3) | 152 (16.6) | 208 (18.8) | 105 (17.4) | 255 (18.0) | 136 (16.3) | 204 (18.6) | 135 (17.0) | 225 (18.3) |
| Some physical activity | 1,561 (77.2) | 100 (74.1) | 1,459 (77.4) | 65 (69.9) | 1,496 (77.5) | 715 (78.1) | 846 (76.4) | 468 (77.4) | 1,093 (77.1) | 652 (78.4) | 842 (76.7) | 615 (77.6) | 946 (76.9) |
| No physical activity | 93 (4.6) | 5 (3.7) | 88 (4.7) | 2 (2.2) | 91 (4.7) | 44 (4.8) | 49 (4.4) | 28 (4.6) | 65 (4.6) | 42 (5.0) | 45 (4.1) | 39 (4.9) | 54 (4.4) |
| Missing physical activity | 9 (0.4) | 1 (0.7) | 8 (0.4) | 0 (0.0) | 9 (0.5) | 5 (0.5) | 4 (0.4) | 4 (0.7) | 5 (0.4) | 2 (0.2) | 7 (0.6) | 4 (0.5) | 5 (0.4) |
| ***Sleep health dimensions*** |  |  |  |  |  |  |  |  |  |  |  |  |  |
| Sleep duration |  |  |  |  |  |  |  |  |  |  |  |  |  |
| Short (< 7 hrs) | 667 (33.0) | 44 (32.6) | 621 (32.9) | 28 (30.1) | 639 (33.1) | 309 (33.7) | 358 (32.3) | 207 (34.2) | 460 (32.4) | 296 (35.6) | 341 (31.1) | 285 (35.9) | 382 (31.1) |
| Recommended (≥7 hrs) | 1,345 (66.5) | 91 (67.4) | 1,253 (66.5) | 64 (68.8) | 1,281 (66.4) | 602 (65.7) | 743 (67.1) | 394 (65.1) | 951 (67.1) | 533 (64.1) | 749 (68.2) | 504 (63.6) | 841 (68.4) |
| Missing | 11 (0.5) | 0 (0.0) | 11 (0.6) | 1 (1.1) | 10 (0.5) | 5 (0.5) | 6 (0.5) | 4 (0.7) | 7 (0.5) | 3 (0.4) | 8 (0.7) | 4 (0.5) | 7 (0.6) |
| Long sleep onset latency |  |  |  |  |  |  |  |  |  |  |  |  |  |
| Yes | 510 (25.2) | 34 (25.2) | 475 (25.2) | 22 (23.7) | 488 (25.3) | 248 (27.1) | 262 (23.7) | 165 (27.3) | 345 (24.3) | 211 (25.4) | 266 (24.2) | 217 (27.4) | 293 (23.8) |
| No | 1,502 (74.2) | 101 (74.8) | 1,399 (74.2) | 70 (75.3) | 1,432 (74.2) | 663 (72.4) | 839 (75.8) | 437 (72.2) | 1,065 (75.1) | 618 (74.3) | 824 (75.0) | 572 (72.1) | 930 (75.6) |
| Missing | 11 (0.5) | 0 (0.0) | 11 (0.6) | 1 (1.1) | 10 (0.5) | 5 (0.5) | 6 (0.5) | 3 (0.5) | 8 (0.6) | 3 (0.4) | 8 (0.7) | 4 (0.5) | 7 (0.6) |
| Sleep maintenance difficulty |  |  |  |  |  |  |  |  |  |  |  |  |  |
| Yes | 629 (31.1) | 34 (25.2) | 594 (31.5) | 28 (30.1) | 601 (31.1) | 307 (33.5) | 322 (29.1) | 199 (32.9) | 430 (30.3) | 251 (30.2) | 351 (32.0) | 253 (31.9) | 376 (30.6) |
| No | 1,369 (67.7) | 101 (74.8) | 1,266 (67.2) | 62 (66.7) | 1,307 (67.7) | 598 (65.3) | 771 (69.6) | 402 (66.4) | 967 (68.2) | 572 (68.8) | 731 (66.6) | 532 (67.1) | 837 (68.0) |
| Missing | 25 (1.2) | 0 (0.0) | 25 (1.3) | 3 (3.2) | 22 (1.1) | 11 (1.2) | 14 (1.3) | 4 (0.7) | 21 (1.5) | 9 (1.1) | 16 (1.5) | 8 (1.0) | 17 (1.4) |
| Daytime dysfunction |  |  |  |  |  |  |  |  |  |  |  |  |  |
| Yes | 24 (1.2) | 1 (0.7) | 23 (1.2) | 2 (2.2) | 22 (1.1) | 13 (1.4) | 11 (1.0) | 8 (1.3) | 16 (1.1) | 8 (1.0) | 14 (1.3) | 11 (1.4) | 13 (1.1) |
| No | 1,974 (97.6) | 132 (97.8) | 1,840 (97.6) | 89 (95.7) | 1,885 (97.7) | 891 (97.3) | 1,083 (97.8) | 590 (97.5) | 1,384 (97.6) | 815 (98.0) | 1,068 (97.3) | 773 (97.5) | 1,201 (97.6) |
| Missing | 25 (1.2) | 2 (1.5) | 22 (1.2) | 2 (2.2) | 23 (1.2) | 12 (1.3) | 13 (1.2) | 7 (1.2) | 18 (1.3) | 9 (1.1) | 16 (1.5) | 9 (1.1) | 16 (1.3) |
| Diagnosed insomnia |  |  |  |  |  |  |  |  |  |  |  |  |  |
| Yes | 49 (2.4) | 3 (2.2) | 46 (2.4) | 0 (0.0) | 49 (2.5) | 22 (2.4) | 27 (2.4) | 11 (1.8) | 38 (2.7) | 22 (2.6) | 25 (2.3) | 15 (1.9) | 34 (2.8) |
| No | 1,961 (96.9) | 132 (97.8) | 1,826 (96.9) | 91 (97.8) | 1,870 (96.9) | 888 (96.9) | 1,073 (96.9) | 591 (97.7) | 1,370 (96.6) | 806 (96.9) | 1,064 (96.9) | 773 (97.5) | 1,188 (96.6) |
| Missing | 13 (0.6) | 0 (0.0) | 13 (0.7) | 2 (2.2) | 11 (0.6) | 6 (0.7) | 7 (0.6) | 3 (0.5) | 10 (0.7) | 4 (0.5) | 9 (0.8) | 5 (0.6) | 8 (0.7) |
| Diagnosed sleep apnea |  |  |  |  |  |  |  |  |  |  |  |  |  |
| Yes | 191 (9.4) | 10 (7.4) | 181 (9.6) | 4 (4.3) | 187 (9.7) | 88 (9.6) | 103 (9.3) | 42 (6.9) | 149 (10.5) | 94 (11.3) | 93 (8.5) | 70 (8.8) | 121 (9.8) |
| No | 1,819 (89.9) | 125 (92.6) | 1,691 (89.7) | 87 (93.5) | 1,732 (89.7) | 822 (89.7) | 997 (90.1) | 560 (92.6) | 1,259 (88.8) | 734 (88.2) | 996 (90.7) | 718 (90.5) | 1,101 (89.5) |
| Missing | 13 (0.6) | 0 (0.0) | 13 (0.7) | 2 (2.2) | 11 (0.6) | 6 (0.7) | 7 (0.6) | 3 (0.5) | 10 (0.7) | 4 (0.5) | 9 (0.8) | 5 (0.6) | 8 (0.7) |
| Cumulative poor sleep score<sup>10</sup> |  |  |  |  |  |  |  |  |  |  |  |  |  |
| High | 201 (9.9) | 12 (8.9) | 188 (10.0) | 7 (7.5) | 194 (10.1) | 98 (10.7) | 103 (9.3) | 62 (10.2) | 139 (9.8) | 83 (10.0) | 108 (9.8) | 84 (10.6) | 117 (9.5) |
| Low | 1,812 (89.6) | 123 (91.1) | 1,687 (89.5) | 85 (91.4) | 1,727 (89.5) | 813 (88.8) | 999 (90.2) | 540 (89.3) | 1,272 (89.7) | 746 (89.7) | 983 (89.5) | 705 (88.9) | 1,107 (90.0) |
| Missing | 10 (0.5) | 0 (0.0) | 10 (0.5) | 1 (1.1) | 9 (0.5) | 5 (0.5) | 5 (0.5) | 3 (0.5) | 7 (0.5) | 3 (0.4) | 7 (0.6) | 4 (0.5) | 6 (0.5) |
| Latent class of multidimensional sleep<sup>11,12</sup> |  |  |  |  |  |  |  |  |  |  |  |  |  |
| Favorable sleep | 1,911 (85.71) | 127 (84.8) | 1,781 (85.8) | 90 (88.4) | 1,821 (85.6) | 858 (84.2) | 1,053 (87.0) | 568 (83.8) | 1,343 (86.5) | 801 (86.0) | 1,029 (86.1) | 750 (84.1) | 1,161 (86.8) |
| Poor sleep | 319 (14.29) | 23 (15.2) | 295 (14.2) | 12 (11.6) | 307 (14.4) | 161 (15.8) | 158 (13.0) | 110 (16.2) | 209 (13.5) | 131 (14.0) | 167 (13.9) | 142 (15.9) | 177 (13.2) |

Data are presented as mean ± standard deviation or n (%).
<sup>1</sup>Missing educational attainment: n = 284
<sup>2</sup>Absence of a central heating system was assessed by asking participants, 'Does your current residence have a central heating system with ducts that blow air into most rooms?'. Participants responded 'yes' or 'no'.
<sup>3</sup>Absence of a cooling system was assessed by asking participants, 'Do you use air conditioning to cool your current residence?'. Participants responded 'yes' or 'no'.
<sup>4</sup>Moisture, mildew, or mold was assessed by asking participants four questions regarding dampness, mildew odor or musty smell, renovations/repairs due to moisture damage, and presence of mold: '(1) During the past 12 months, has there been water or dampness in your residence from broken pipes, leaks, heavy rain, or floods', dichotomized as 'yes' or 'no'; (2) 'How many weeks in the last 52 weeks (1 year) has your residence had a mildew odor or musty smell', dichotomized as 'yes' for ≥1 week and 'no' for 0 weeks; (3) 'During the time you have lived there, have there been renovations or repairs (due to moisture damage) in your residence?', dichotomized as 'yes' or 'no'; and (4) 'How many weeks in the last 52 weeks (1 year) have you noticed mold in your residence dichotomized as 'yes' for ≥ 1 week and 'no' for 0 weeks. The responses to the prior four questions to capture moisture, mildew, or mold were combined and dichotomized as ‘yes’ if participants responded ‘yes’ or ‘1 or more weeks’ to any of the questions versus ‘no’ if participants responded ‘no’ or ‘0 weeks’ to all the questions. Further, if participants left ≤3 responses blank but reported ‘no’ to at least one question about moisture, mildew, or mold (~4% of observations), response was categorized as ‘no’. If participants did not respond to any of the four questions, moisture, mildew, or mold was coded as missing.
<sup>5</sup>Renovations/repairs for anything other than moisture was assessed by asking participants, 'Other than for moisture damage, has there been painting, wall-papering, or floor refinishing in your current residence during the past 12 months?'. Participants responded 'yes' or 'no'.
<sup>6</sup>Pests was assessed by asking participants, 'During the time you have been living in your current residence, has your residence ever been treated regularly with insecticides or pesticides, either by you or someone else?'. Participants responded 'yes' or 'no'.
<sup>7</sup>Adverse housing conditions is a cumulative measure of all adverse physical housing conditions. This was defined as 'High' if participants reported ≥ 2 housing exposures and 'Low' if participants reported < 2 housing exposures.
<sup>8</sup>Missing housing conditions among ≤ 12th grade/high school graduate or equivalent (GED): 'Heating' (n = 1); 'Moisture, mildew, or mold' (n = 1); 'Pests' (n = 8)
<sup>9</sup>Individuals reported physical activity responding to three questions: (1) 'Times per week on average spent exercising more than 15 minutes - mild exercise', (2) 'Times per week on average spent exercising more than 15 minutes - moderate exercise', and (3) 'Times per week on average spent exercising more than 15 minutes - strenuous exercise'. Physical activity was defined as 'Met physical activity requirements' if participants reported any combination of having 75 minutes of strenuous exercise or 150 minutes of moderate exercise, 'Some physical activity' if participants reported any amount of exercise less than 75 minutes of strenuous exercise or 150 minutes of moderate exercise, and 'No physical activity if participants reported 0 times per week for mild, moderate, and strenuous exercise.
<sup>10</sup>Cumulative poor sleep score was derived by allotting one point per sleep dimension. High poor sleep score was defined as having a score of ≥ 3 sleep health dimensions. Low poor sleep score was defined as having a score of < 3 sleep health dimensions.
<sup>11</sup>The sum counts may not match the total N because pooled estimates are based on averaged class proportions across imputations. Pooled results reflect averaged proportions rather than raw counts.
<sup>12</sup>Multiple imputation was applied only to the covariates in the latent class model. Since latent class indicators were not imputed, individuals missing all latent class indicators could not be assigned a posterior class probability and as such, were excluded from the latent class frequency counts.
<sup>13</sup>Missing housing conditions among some college/technical or vocational degree: 'Heating' (n = 4); 'Moisture, mildew, or mold' (n = 1); 'Pests' (n = 19)
<sup>14</sup>Missing housing conditions among Bachelor's degree or higher: 'Heating' (n = 3); 'Pests' (n = 93)

**Supplemental Table 8.** Sociodemographic characteristics, health behaviors, clinical characteristics, residential characteristics, and sleep health dimensions of PEGS participants (n = 3,070) by housing conditions and type of current residence^1^.

| **Characteristic** | **Total** | **Heating<sup>2</sup>** |  | **Cooling<sup>3</sup>** |  | **Moisture, mildew, or mold<sup>4</sup>** |  | **Renovations/<br>repairs for anything other than moisture<sup>5</sup>** |  | **Pests<sup>6</sup>** |  | **Adverse housing conditions<sup>7</sup>** |  |
|---|---|---|---|---|---|---|---|---|---|---|---|---|---|
| **Apartment<sup>8</sup>** |  |  |  |  |  |  |  |  |  |  |  |  |  |
|  |  | **No** | **Yes** | **No** | **Yes** | **Yes** | **No** | **Yes** | **No** | **Yes** | **No** | **High** | **Low** |
| Total | 298 (9.7) | 49 (16.5) | 248 (83.5) | 24 (8.1) | 274 (91.9) | 128 (43.1) | 169 (56.9) | 78 (26.2) | 220 (73.8) | 104 (42.8) | 139 (57.2) | 118 (39.6) | 180 (60.4) |
| ***Sociodemographic characteristics*** |  |  |  |  |  |  |  |  |  |  |  |  |  |
| Age (years) | 44.5 ± 16.6 | 38.0 ± 13.5 | 45.8 ± 16.9 | 39.4 ± 12.1 | 45.0 ± 16.9 | 43.5 ± 15.2 | 45.2 ± 17.6 | 42.5 ± 15.4 | 45.3 ± 17.0 | 43.3 ± 16.1 | 46.5 ± 17.1 | 40.8 ± 13.7 | 47.0 ± 17.8 |
| Sex |  |  |  |  |  |  |  |  |  |  |  |  |  |
| Men | 87 (29.2) | 23 (46.9) | 63 (25.4) | 13 (54.2) | 74 (27.0) | 35 (27.3) | 51 (30.2) | 21 (26.9) | 66 (30.0) | 24 (23.1) | 49 (35.3) | 40 (33.9) | 47 (26.1) |
| Women | 209 (70.1) | 25 (51.0) | 184 (74.2) | 11 (45.8) | 198 (72.3) | 91 (71.1) | 118 (69.8) | 57 (73.1) | 152 (69.1) | 80 (76.9) | 88 (63.3) | 77 (65.3) | 132 (73.3) |
| Missing | 2 (0.7) | 1 (2.0) | 1 (0.4) | 0 (0.0) | 2 (0.7) | 2 (1.6) | 0 (0.0) | 0 (0.0) | 2 (0.9) | 0 (0.0) | 2 (1.4) | 1 (0.8) | 1 (0.6) |
| Race and ethnicity |  |  |  |  |  |  |  |  |  |  |  |  |  |
| Hispanic or Latino | 12 (4.0) | 4 (8.2) | 8 (3.2) | 1 (4.2) | 11 (4.0) | 6 (4.7) | 6 (3.6) | 4 (5.1) | 8 (3.6) | 6 (5.8) | 1 (0.7) | 8 (6.8) | 4 (2.2) |
| Non-Hispanic Black | 52 (17.4) | 2 (4.1) | 50 (20.2) | 4 (16.7) | 48 (17.5) | 22 (17.2) | 30 (17.8) | 6 (7.7) | 46 (20.9) | 17 (16.3) | 27 (19.4) | 16 (13.6) | 36 (20.0) |
| Non-Hispanic White | 202 (67.8) | 39 (79.6) | 162 (65.3) | 19 (79.2) | 183 (66.8) | 81 (63.3) | 120 (71.0) | 60 (76.9) | 142 (64.5) | 68 (65.4) | 100 (71.9) | 80 (67.8) | 122 (67.8) |
| Another race and ethnicity | 31 (10.4) | 4 (8.2) | 27 (10.9) | 0 (0.0) | 31 (11.3) | 18 (14.1) | 13 (7.7) | 8 (10.3) | 23 (10.5) | 13 (12.5) | 10 (7.2) | 14 (11.9) | 17 (9.4) |
| Missing | 1 (0.3) | 0 (0.0) | 1 (0.4) | 0 (0.0) | 1 (0.4) | 1 (0.8) | 0 (0.0) | 0 (0.0) | 1 (0.5) | 0 (0.0) | 1 (0.7) | 0 (0.0) | 1 (0.6) |
| Educational attainment |  |  |  |  |  |  |  |  |  |  |  |  |  |
| ≤ High School/GED | 20 (6.7) | 1 (2.0) | 18 (7.3) | 2 (8.3) | 18 (6.6) | 5 (3.9) | 14 (8.3) | 4 (5.1) | 16 (7.3) | 9 (8.7) | 7 (5.0) | 6 (5.1) | 14 (7.8) |
| Some college/technical or vocational degree | 44 (14.8) | 3 (6.1) | 41 (16.5) | 1 (4.2) | 43 (15.7) | 21 (16.4) | 23 (13.6) | 14 (17.9) | 30 (13.6) | 24 (23.1) | 17 (12.2) | 19 (16.1) | 25 (13.9) |
| ≥ Bachelor’s degree | 193 (64.8) | 42 (85.7) | 151 (60.9) | 18 (75.0) | 175 (63.9) | 80 (62.5) | 113 (66.9) | 52 (66.7) | 141 (64.1) | 49 (47.1) | 101 (72.7) | 74 (62.7) | 119 (66.1) |
| Missing | 41 (13.8) | 3 (6.1) | 38 (15.3) | 3 (12.5) | 38 (13.9) | 22 (17.2) | 19 (11.2) | 8 (10.3) | 33 (15.0) | 22 (21.2) | 14 (10.1) | 19 (16.1) | 22 (12.2) |
| Annual household income |  |  |  |  |  |  |  |  |  |  |  |  |  |
| <\$20,000 - \$49,999 | 136 (45.6) | 24 (49.0) | 112 (45.2) | 10 (41.7) | 126 (46.0) | 56 (43.8) | 80 (47.3) | 34 (43.6) | 102 (46.4) | 51 (49.0) | 61 (43.9) | 54 (45.8) | 82 (45.6) |
| \$50,0000 - \$79,999 | 59 (19.8) | 9 (18.4) | 50 (20.2) | 3 (12.5) | 56 (20.4) | 25 (19.5) | 34 (20.1) | 17 (21.8) | 42 (19.1) | 15 (14.4) | 30 (21.6) | 18 (15.3) | 41 (22.8) |
| ≥ \$80,000 | 57 (19.1) | 12 (24.5) | 45 (18.1) | 6 (25.0) | 51 (18.6) | 22 (17.2) | 35 (20.7) | 19 (24.4) | 38 (17.3) | 15 (14.4) | 32 (23.0) | 25 (21.2) | 32 (17.8) |
| Missing | 46 (15.4) | 4 (8.2) | 41 (16.5) | 5 (20.8) | 41 (15.0) | 25 (19.5) | 20 (11.8) | 8 (10.3) | 38 (17.3) | 23 (22.1) | 16 (11.5) | 21 (17.8) | 25 (13.9) |
| ***Residential characteristics*** |  |  |  |  |  |  |  |  |  |  |  |  |  |
| Urbanicity/Rurality of current residence |  |  |  |  |  |  |  |  |  |  |  |  |  |
| Urban | 156 (52.3) | 40 (81.6) | 116 (46.8) | 18 (75.0) | 138 (50.4) | 68 (53.1) | 88 (52.1) | 43 (55.1) | 113 (51.4) | 57 (54.8) | 74 (53.2) | 75 (63.6) | 81 (45.0) |
| Suburban | 77 (25.8) | 5 (10.2) | 72 (29.0) | 3 (12.5) | 74 (27.0) | 35 (27.3) | 42 (24.9) | 20 (25.6) | 57 (25.9) | 25 (24.0) | 31 (22.3) | 26 (22.0) | 51 (28.3) |
| Small town | 48 (16.1) | 2 (4.1) | 46 (18.5) | 1 (4.2) | 47 (17.2) | 15 (11.7) | 33 (19.5) | 10 (12.8) | 38 (17.3) | 16 (15.4) | 26 (18.7) | 9 (7.6) | 39 (21.7) |
| Rural | 7 (2.3) | 1 (2.0) | 6 (2.4) | 0 (0.0) | 7 (2.6) | 7 (5.5) | 0 (0.0) | 3 (3.8) | 4 (1.8) | 3 (2.9) | 3 (2.2) | 5 (4.2) | 2 (1.1) |
| Other residence location | 3 (1.0) | 1 (2.0) | 2 (0.8) | 1 (4.2) | 2 (0.7) | 1 (0.8) | 2 (1.2) | 0 (0.0) | 3 (1.4) | 2 (1.9) | 1 (0.7) | 1 (0.8) | 2 (1.1) |
| Missing | 7 (2.3) | 0 (0.0) | 6 (2.4) | 1 (4.2) | 6 (2.2) | 2 (1.6) | 4 (2.4) | 2 (2.6) | 5 (2.3) | 1 (1.0) | 4 (2.9) | 2 (1.7) | 5 (2.8) |
| Duration of residency (months) | 55.3 ± 74.8 | 34.1 ± 49.3 | 59.5 ± 78.4 | 26.8 ± 28.3 | 57.7 ± 77.1 | 72.9 ± 88.8 | 42.0 ± 59.2 | 37.9 ± 66.6 | 61.5 ± 76.8 | 76.8 ± 95.8 | 50.4 ± 61.1 | 59.2 ± 84.5 | 52.7 ± 67.9 |
| ***Health behaviors and clinical characteristics*** |  |  |  |  |  |  |  |  |  |  |  |  |  |
| Body Mass Index (BMI, kg/m<sup>2</sup>) |  |  |  |  |  |  |  |  |  |  |  |  |  |
| Underweight (<18.5 kg/m<sup>2</sup>) | 6 (2.0) | 1 (2.0) | 5 (2.0) | 0 (0.0) | 6 (2.2) | 3 (2.3) | 3 (1.8) | 2 (2.6) | 4 (1.8) | 0 (0.0) | 6 (4.3) | 2 (1.7) | 4 (2.2) |
| Recommended weight (18.5 - < 25 kg/m<sup>2</sup>) | 113 (37.9) | 25 (51.0) | 88 (35.5) | 15 (62.5) | 98 (35.8) | 43 (33.6) | 70 (41.4) | 32 (41.0) | 81 (36.8) | 34 (32.7) | 55 (39.6) | 48 (40.7) | 65 (36.1) |
| Overweight (25 - < 30 kg/m<sup>2</sup>) | 74 (24.8) | 12 (24.5) | 62 (25.0) | 1 (4.2) | 73 (26.6) | 32 (25.0) | 42 (24.9) | 20 (25.6) | 54 (24.5) | 23 (22.1) | 36 (25.9) | 27 (22.9) | 47 (26.1) |
| Obesity (≥ 30 kg/m<sup>2</sup>) | 60 (20.1) | 7 (14.3) | 52 (21.0) | 4 (16.7) | 56 (20.4) | 27 (21.1) | 32 (18.9) | 16 (20.5) | 44 (20.0) | 24 (23.1) | 26 (18.7) | 21 (17.8) | 39 (21.7) |
| Missing | 45 (15.1) | 4 (8.2) | 41 (16.5) | 4 (16.7) | 41 (15.0) | 23 (18.0) | 22 (13.0) | 8 (10.3) | 37 (16.8) | 23 (22.1) | 16 (11.5) | 20 (16.9) | 25 (13.9) |
| Current smoking |  |  |  |  |  |  |  |  |  |  |  |  |  |
| Yes | 31 (10.4) | 4 (8.2) | 26 (10.5) | 2 (8.3) | 29 (10.6) | 16 (12.5) | 14 (8.3) | 8 (10.3) | 23 (10.5) | 10 (9.6) | 16 (11.5) | 13 (11.0) | 18 (10.0) |
| No | 226 (75.8) | 42 (85.7) | 184 (74.2) | 19 (79.2) | 207 (75.5) | 90 (70.3) | 136 (80.5) | 62 (79.5) | 164 (74.5) | 72 (69.2) | 109 (78.4) | 86 (72.9) | 140 (77.8) |
| Missing | 41 (13.8) | 3 (6.1) | 38 (15.3) | 3 (12.5) | 38 (13.9) | 22 (17.2) | 19 (11.2) | 8 (10.3) | 33 (15.0) | 22 (21.2) | 14 (10.1) | 19 (16.1) | 22 (12.2) |
| Current alcohol use |  |  |  |  |  |  |  |  |  |  |  |  |  |
| Yes | 192 (64.4) | 41 (83.7) | 150 (60.5) | 18 (75.0) | 174 (63.5) | 77 (60.2) | 114 (67.5) | 54 (69.2) | 138 (62.7) | 54 (51.9) | 97 (69.8) | 72 (61.0) | 120 (66.7) |
| No | 50 (16.8) | 3 (6.1) | 47 (19.0) | 3 (12.5) | 47 (17.2) | 25 (19.5) | 25 (14.8) | 12 (15.4) | 38 (17.3) | 20 (19.2) | 23 (16.5) | 21 (17.8) | 29 (16.1) |
| Missing | 56 (18.8) | 5 (10.2) | 51 (20.6) | 3 (12.5) | 53 (19.3) | 26 (20.3) | 30 (17.8) | 12 (15.4) | 44 (20.0) | 30 (28.8) | 19 (13.7) | 25 (21.2) | 31 (17.2) |
| Sleep medication use |  |  |  |  |  |  |  |  |  |  |  |  |  |
| Yes | 28 (9.4) | 3 (6.1) | 25 (10.1) | 1 (4.2) | 27 (9.9) | 14 (10.9) | 14 (8.3) | 6 (7.7) | 22 (10.0) | 13 (12.5) | 11 (7.9) | 13 (11.0) | 15 (8.3) |
| No | 268 (89.9) | 46 (93.9) | 222 (89.5) | 22 (91.7) | 246 (89.8) | 114 (89.1) | 154 (91.1) | 72 (92.3) | 196 (89.1) | 91 (87.5) | 126 (90.6) | 105 (89.0) | 163 (90.6) |
| Missing | 2 (0.7) | 0 (0.0) | 1 (0.4) | 1 (4.2) | 1 (0.4) | 0 (0.0) | 1 (0.6) | 0 (0.0) | 2 (0.9) | 0 (0.0) | 2 (1.4) | 0 (0.0) | 2 (1.1) |
| Physical activity<sup>9</sup> |  |  |  |  |  |  |  |  |  |  |  |  |  |
| Met physical activity guidelines | 56 (18.8) | 12 (24.5) | 44 (17.7) | 9 (37.5) | 47 (17.2) | 24 (18.8) | 32 (18.9) | 16 (20.5) | 40 (18.2) | 15 (14.4) | 30 (21.6) | 22 (18.6) | 34 (18.9) |
| Some physical activity | 217 (72.8) | 37 (75.5) | 180 (72.6) | 13 (54.2) | 204 (74.5) | 97 (75.8) | 120 (71.0) | 56 (71.8) | 161 (73.2) | 78 (75.0) | 101 (72.7) | 89 (75.4) | 128 (71.1) |
| No physical activity | 22 (7.4) | 0 (0.0) | 22 (8.9) | 1 (4.2) | 21 (7.7) | 6 (4.7) | 16 (9.5) | 5 (6.4) | 17 (7.7) | 10 (9.6) | 7 (5.0) | 6 (5.1) | 16 (8.9) |
| Missing | 3 (1.0) | 0 (0.0) | 2 (0.8) | 1 (4.2) | 2 (0.7) | 1 (0.8) | 1 (0.6) | 1 (1.3) | 2 (0.9) | 1 (1.0) | 1 (0.7) | 1 (0.8) | 2 (1.1) |
| ***Sleep health dimensions*** |  |  |  |  |  |  |  |  |  |  |  |  |  |
| Sleep duration |  |  |  |  |  |  |  |  |  |  |  |  |  |
| Short (< 7 hrs) | 112 (37.6) | 22 (44.9) | 89 (35.9) | 10 (41.7) | 102 (37.2) | 51 (39.8) | 60 (35.5) | 27 (34.6) | 85 (38.6) | 45 (43.3) | 49 (35.3) | 53 (44.9) | 59 (32.8) |
| Recommended (≥7 hrs) | 186 (62.4) | 27 (55.1) | 159 (64.1) | 14 (58.3) | 172 (62.8) | 77 (60.2) | 109 (64.5) | 51 (65.4) | 135 (61.4) | 59 (56.7) | 90 (64.7) | 65 (55.1) | 121 (67.2) |
| Missing | 0 (0.0) | 0 (0.0) | 0 (0.0) | 0 (0.0) | 0 (0.0) | 0 (0.0) | 0 (0.0) | 0 (0.0) | 0 (0.0) | 0 (0.0) | 0 (0.0) | 0 (0.0) | 0 (0.0) |
| Long sleep onset latency |  |  |  |  |  |  |  |  |  |  |  |  |  |
| Yes | 110 (36.9) | 15 (30.6) | 94 (37.9) | 6 (25.0) | 104 (38.0) | 48 (37.5) | 61 (36.1) | 30 (38.5) | 80 (36.4) | 42 (40.4) | 46 (33.1) | 44 (37.3) | 66 (36.7) |
| No | 188 (63.1) | 34 (69.4) | 154 (62.1) | 18 (75.0) | 170 (62.0) | 80 (62.5) | 108 (63.9) | 48 (61.5) | 140 (63.6) | 62 (59.6) | 93 (66.9) | 74 (62.7) | 114 (63.3) |
| Missing | 0 (0.0) | 0 (0.0) | 0 (0.0) | 0 (0.0) | 0 (0.0) | 0 (0.0) | 0 (0.0) | 0 (0.0) | 0 (0.0) | 0 (0.0) | 0 (0.0) | 0 (0.0) | 0 (0.0) |
| Sleep maintenance difficulty |  |  |  |  |  |  |  |  |  |  |  |  |  |
| Yes | 100 (33.6) | 11 (22.4) | 88 (35.5) | 7 (29.2) | 93 (33.9) | 48 (37.5) | 51 (30.2) | 27 (34.6) | 73 (33.2) | 42 (40.4) | 44 (31.7) | 40 (33.9) | 60 (33.3) |
| No | 195 (65.4) | 38 (77.6) | 157 (63.3) | 17 (70.8) | 178 (65.0) | 78 (60.9) | 117 (69.2) | 51 (65.4) | 144 (65.5) | 59 (56.7) | 95 (68.3) | 76 (64.4) | 119 (66.1) |
| Missing | 3 (1.0) | 0 (0.0) | 3 (1.2) | 0 (0.0) | 3 (1.1) | 2 (1.6) | 1 (0.6) | 0 (0.0) | 3 (1.4) | 3 (2.9) | 0 (0.0) | 2 (1.7) | 1 (0.6) |
| Daytime dysfunction |  |  |  |  |  |  |  |  |  |  |  |  |  |
| Yes | 6 (2.0) | 0 (0.0) | 6 (2.4) | 0 (0.0) | 6 (2.2) | 4 (3.1) | 2 (1.2) | 3 (3.8) | 3 (1.4) | 3 (2.9) | 2 (1.4) | 4 (3.4) | 2 (1.1) |
| No | 289 (97.0) | 49 (100.0) | 239 (96.4) | 23 (95.8) | 266 (97.1) | 121 (94.5) | 167 (98.8) | 75 (96.2) | 214 (97.3) | 101 (97.1) | 134 (96.4) | 113 (95.8) | 176 (97.8) |
| Missing | 3 (1.0) | 0 (0.0) | 3 (1.2) | 1 (4.2) | 2 (0.7) | 3 (2.3) | 0 (0.0) | 0 (0.0) | 3 (1.4) | 0 (0.0) | 3 (2.2) | 1 (0.8) | 2 (1.1) |
| Diagnosed insomnia |  |  |  |  |  |  |  |  |  |  |  |  |  |
| Yes | 13 (4.4) | 2 (4.1) | 11 (4.4) | 0 (0.0) | 13 (4.7) | 7 (5.5) | 6 (3.6) | 5 (6.4) | 8 (3.6) | 9 (8.7) | 3 (2.2) | 7 (5.9) | 6 (3.3) |
| No | 284 (95.3) | 47 (95.9) | 236 (95.2) | 24 (100.0) | 260 (94.9) | 121 (94.5) | 162 (95.9) | 73 (93.6) | 211 (95.9) | 94 (90.4) | 136 (97.8) | 111 (94.1) | 173 (96.1) |
| Missing | 1 (0.3) | 0 (0.0) | 1 (0.4) | 0 (0.0) | 1 (0.4) | 0 (0.0) | 1 (0.6) | 0 (0.0) | 1 (0.5) | 1 (1.0) | 0 (0.0) | 0 (0.0) | 1 (0.6) |
| Diagnosed sleep apnea |  |  |  |  |  |  |  |  |  |  |  |  |  |
| Yes | 16 (5.4) | 2 (4.1) | 14 (5.6) | 1 (4.2) | 15 (5.5) | 5 (3.9) | 11 (6.5) | 3 (3.8) | 13 (5.9) | 7 (6.7) | 7 (5.0) | 6 (5.1) | 10 (5.6) |
| No | 281 (94.3) | 47 (95.9) | 233 (94.0) | 23 (95.8) | 258 (94.2) | 123 (96.1) | 157 (92.9) | 75 (96.2) | 206 (93.6) | 96 (92.3) | 132 (95.0) | 112 (94.9) | 169 (93.9) |
| Missing | 1 (0.3) | 0 (0.0) | 1 (0.4) | 0 (0.0) | 1 (0.4) | 0 (0.0) | 1 (0.6) | 0 (0.0) | 1 (0.5) | 1 (1.0) | 0 (0.0) | 0 (0.0) | 1 (0.6) |
| Cumulative poor sleep score<sup>10</sup> |  |  |  |  |  |  |  |  |  |  |  |  |  |
| High | 47 (15.8) | 6 (12.2) | 40 (16.1) | 2 (8.3) | 45 (16.4) | 25 (19.5) | 21 (12.4) | 11 (14.1) | 36 (16.4) | 22 (21.2) | 21 (15.1) | 20 (16.9) | 27 (15.0) |
| Low | 251 (84.2) | 43 (87.8) | 208 (83.9) | 22 (91.7) | 229 (83.6) | 103 (80.5) | 148 (87.6) | 67 (85.9) | 184 (83.6) | 82 (78.8) | 118 (84.9) | 98 (83.1) | 153 (85.0) |
| Missing | 0 (0.0) | 0 (0.0) | 0 (0.0) | 0 (0.0) | 0 (0.0) | 0 (0.0) | 0 (0.0) | 0 (0.0) | 0 (0.0) | 0 (0.0) | 0 (0.0) | 0 (0.0) | 0 (0.0) |
| Latent class of multidimensional sleep<sup>11,12</sup> |  |  |  |  |  |  |  |  |  |  |  |  |  |
| Favorable sleep | 210 (70.2) | 37 (75.6) | 173 (69.4) | 20 (82.6) | 190 (69.1) | 82 (64.2) | 128 (75.2) | 54 (69.0) | 156 (70.7) | 65 (62.6) | 105 (74.9) | 77 (65.3) | 133 (73.5) |
| Poor sleep | 89 (29.8) | 12 (24.4) | 76 (30.6) | 4 (17.4) | 85 (30.9) | 46 (35.8) | 42 (24.8) | 24 (31.0) | 65 (29.3) | 39 (37.4) | 35 (25.1) | 41 (34.7) | 48 (26.5) |
| **Detached House<sup>13</sup>** |  |  |  |  |  |  |  |  |  |  |  |  |  |
| **Characteristic** | **Total** | **Heating<sup>2</sup>** |  | **Cooling<sup>3</sup>** |  | **Moisture, mildew, or mold<sup>4</sup>** |  | **Renovations/repairs for anything other than moisture<sup>5</sup>** |  | **Pests<sup>6</sup>** |  | **Adverse housing conditions<sup>7</sup>** |  |
|  |  | **No** | **Yes** | **No** | **Yes** | **Yes** | **No** | **Yes** | **No** | **Yes** | **No** | **High** | **Low** |
| Total | 2,311 (75.5) | 124 (5.4) | 2,183 (94.6) | 74 (3.2) | 2,237 (96.8) | 1,027 (44.4) | 1,284 (55.6) | 717 (31.0) | 1,594 (69.0) | 1,009 (44.6) | 1,252 (55.4) | 920 (39.8) | 1,391 (60.2) |
| ***Sociodemographic characteristics*** |  |  |  |  |  |  |  |  |  |  |  |  |  |
| Age (years) | 54.9 ± 13.7 | 51.8 ± 13.8 | 55.1 ± 13.7 | 53.0 ± 13.9 | 55.0 ± 13.68 | 56.2 ± 13.2 | 53.9 ± 14.0 | 51.2 ± 13.3 | 56.5 ± 13.5 | 55.1 ± 13.6 | 55.2 ± 13.5 | 54.4 ± 13.6 | 55.2 ± 13.8 |
| Sex |  |  |  |  |  |  |  |  |  |  |  |  |  |
| Men | 761 (32.9) | 34 (27.4) | 726 (33.3) | 30 (40.5) | 731 (32.7) | 329 (32.0) | 432 (33.6) | 231 (32.2) | 530 (33.2) | 323 (32.0) | 424 (33.9) | 293 (31.8) | 468 (33.6) |
| Women | 1,544 (66.8) | 89 (71.8) | 1,452 (66.5) | 44 (59.5) | 1,500 (67.1) | 695 (67.7) | 849 (66.1) | 485 (67.6) | 1,059 (66.4) | 684 (67.8) | 824 (65.8) | 626 (68.0) | 918 (66.0) |
| Missing | 6 (0.3) | 1 (0.8) | 5 (0.2) | 0 (0.0) | 6 (0.3) | 3 (0.3) | 3 (0.2) | 1 (0.1) | 5 (0.3) | 2 (0.2) | 4 (0.3) | 1 (0.1) | 5 (0.4) |
| Race and ethnicity |  |  |  |  |  |  |  |  |  |  |  |  |  |
| Hispanic or Latino | 64 (2.8) | 1 (0.8) | 63 (2.9) | 1 (1.4) | 63 (2.8) | 17 (1.7) | 47 (3.7) | 21 (2.9) | 43 (2.7) | 31 (3.1) | 32 (2.6) | 17 (1.8) | 47 (3.4) |
| Non-Hispanic Black | 159 (6.9) | 9 (7.3) | 149 (6.8) | 0 (0.0) | 159 (7.1) | 63 (6.1) | 96 (7.5) | 39 (5.4) | 120 (7.5) | 72 (7.1) | 82 (6.5) | 56 (6.1) | 103 (7.4) |
| Non-Hispanic White | 1,970 (85.2) | 107 (86.3) | 1,860 (85.2) | 66 (89.2) | 1,904 (85.1) | 897 (87.3) | 1,073 (83.6) | 619 (86.3) | 1,351 (84.8) | 858 (85.0) | 1,072 (85.6) | 802 (87.2) | 1,168 (84.0) |
| Another race and ethnicity | 112 (4.8) | 7 (5.6) | 105 (4.8) | 7 (9.5) | 105 (4.7) | 46 (4.5) | 66 (5.1) | 37 (5.2) | 75 (4.7) | 45 (4.5) | 63 (5.0) | 43 (4.7) | 69 (5.0) |
| Missing | 6 (0.3) | 0 (0.0) | 6 (0.3) | 0 (0.0) | 6 (0.3) | 4 (0.4) | 2 (0.2) | 1 (0.1) | 5 (0.3) | 3 (0.3) | 3 (0.2) | 2 (0.2) | 4 (0.3) |
| Educational attainment |  |  |  |  |  |  |  |  |  |  |  |  |  |
| ≤ High School/GED | 96 (4.2) | 5 (4.0) | 91 (4.2) | 1 (1.4) | 95 (4.2) | 24 (2.3) | 72 (5.6) | 20 (2.8) | 76 (4.8) | 31 (3.1) | 62 (5.0) | 19 (2.1) | 77 (5.5) |
| Some college/technical or vocational degree | 446 (19.3) | 34 (27.4) | 410 (18.8) | 10 (13.5) | 436 (19.5) | 179 (17.4) | 267 (20.8) | 132 (18.4) | 314 (19.7) | 189 (18.7) | 248 (19.8) | 167 (18.2) | 279 (20.1) |
| ≥ Bachelor’s degree | 1,567 (67.8) | 74 (59.7) | 1,491 (68.3) | 60 (81.1) | 1,507 (67.4) | 728 (70.9) | 839 (65.3) | 488 (68.1) | 1,079 (67.7) | 692 (68.6) | 842 (67.3) | 641 (69.7) | 926 (66.6) |
| Missing | 202 (8.7) | 11 (8.9) | 191 (8.7) | 3 (4.1) | 199 (8.9) | 96 (9.3) | 106 (8.3) | 77 (10.7) | 125 (7.8) | 97 (9.6) | 100 (8.0) | 93 (10.1) | 109 (7.8) |
| Annual household income |  |  |  |  |  |  |  |  |  |  |  |  |  |
| <\$20,000 - \$49,999 | 444 (19.2) | 45 (36.3) | 399 (18.3) | 24 (32.4) | 420 (18.8) | 200 (19.5) | 244 (19.0) | 122 (17.0) | 322 (20.2) | 147 (14.6) | 281 (22.4) | 158 (17.2) | 286 (20.6) |
| \$50,0000 - \$79,999 | 588 (25.4) | 26 (21.0) | 561 (25.7) | 17 (23.0) | 571 (25.5) | 249 (24.2) | 339 (26.4) | 193 (26.9) | 395 (24.8) | 245 (24.3) | 327 (26.1) | 222 (24.1) | 366 (26.3) |
| ≥ \$80,000 | 1,043 (45.1) | 42 (33.9) | 998 (45.7) | 29 (39.2) | 1,014 (45.3) | 471 (45.9) | 572 (44.5) | 319 (44.5) | 724 (45.4) | 509 (50.4) | 522 (41.7) | 440 (47.8) | 603 (43.4) |
| Missing | 236 (10.2) | 11 (8.9) | 225 (10.3) | 4 (5.4) | 232 (10.4) | 107 (10.4) | 129 (10.0) | 83 (11.6) | 153 (9.6) | 108 (10.7) | 122 (9.7) | 100 (10.9) | 136 (9.8) |
| ***Residential characteristics*** |  |  |  |  |  |  |  |  |  |  |  |  |  |
| Urbanicity/Rurality of current residence |  |  |  |  |  |  |  |  |  |  |  |  |  |
| Urban | 397 (17.2) | 25 (20.2) | 372 (17.0) | 11 (14.9) | 386 (17.3) | 185 (18.0) | 212 (16.5) | 121 (16.9) | 276 (17.3) | 194 (19.2) | 194 (15.5) | 165 (17.9) | 232 (16.7) |
| Suburban | 875 (37.9) | 20 (16.1) | 853 (39.1) | 16 (21.6) | 859 (38.4) | 384 (37.4) | 491 (38.2) | 265 (37.0) | 610 (38.3) | 389 (38.6) | 464 (37.1) | 332 (36.1) | 543 (39.0) |
| Small town | 519 (22.5) | 33 (26.6) | 484 (22.2) | 23 (31.1) | 496 (22.2) | 238 (23.2) | 281 (21.9) | 167 (23.3) | 352 (22.1) | 241 (23.9) | 268 (21.4) | 223 (24.2) | 296 (21.3) |
| Rural | 483 (20.9) | 44 (35.5) | 439 (20.1) | 23 (31.1) | 460 (20.6) | 207 (20.2) | 276 (21.5) | 159 (22.2) | 324 (20.3) | 171 (16.9) | 305 (24.4) | 191 (20.8) | 292 (21.0) |
| Other residence location | 23 (1.0) | 2 (1.6) | 21 (1.0) | 1 (1.4) | 22 (1.0) | 10 (1.0) | 13 (1.0) | 3 (0.4) | 20 (1.3) | 9 (0.9) | 14 (1.1) | 7 (0.8) | 16 (1.2) |
| Missing | 14 (0.6) | 0 (0.0) | 14 (0.6) | 0 (0.0) | 14 (0.6) | 3 (0.3) | 11 (0.9) | 2 (0.3) | 12 (0.8) | 5 (0.5) | 7 (0.6) | 2 (0.2) | 12 (0.9) |
| Duration of residency (months) | 168.5 ± 142.3 | 171.6 ± 179.8 | 168.3 ± 140.0 | 154.4 ± 164.4 | 168.9 ± 141.6 | 191.3 ± 142.1 | 150.2 ± 139.9 | 140.1 ± 126.8 | 181.3 ± 147.1 | 173.4 ± 140.7 | 168.1 ± 143.1 | 178.6 ± 143.3 | 161.7 ± 141.3 |
| ***Health behaviors and clinical characteristics*** |  |  |  |  |  |  |  |  |  |  |  |  |  |
| Current smoking |  |  |  |  |  |  |  |  |  |  |  |  |  |
| Yes | 117 (5.1) | 10 (8.1) | 106 (4.9) | 5 (6.8) | 112 (5.0) | 41 (4.0) | 76 (5.9) | 42 (5.9) | 75 (4.7) | 38 (3.8) | 75 (6.0) | 41 (4.5) | 76 (5.5) |
| No | 1,987 (86.0) | 102 (82.3) | 1,882 (86.2) | 65 (87.8) | 1,922 (85.9) | 891 (86.8) | 1,096 (85.4) | 595 (83.0) | 1,392 (87.3) | 872 (86.4) | 1,073 (85.7) | 782 (85.0) | 1,205 (86.6) |
| Missing | 207 (9.0) | 12 (9.7) | 195 (8.9) | 4 (5.4) | 203 (9.1) | 95 (9.3) | 112 (8.7) | 80 (11.2) | 127 (8.0) | 99 (9.8) | 104 (8.3) | 97 (10.5) | 110 (7.9) |
| Current alcohol use |  |  |  |  |  |  |  |  |  |  |  |  |  |
| Yes | 1,463 (63.3) | 69 (55.6) | 1,392 (63.8) | 49 (66.2) | 1,414 (63.2) | 636 (61.9) | 827 (64.4) | 455 (63.5) | 1,008 (63.2) | 642 (63.6) | 788 (62.9) | 563 (61.2) | 900 (64.7) |
| No | 529 (22.9) | 37 (29.8) | 490 (22.4) | 18 (24.3) | 511 (22.8) | 243 (23.7) | 286 (22.3) | 149 (20.8) | 380 (23.8) | 222 (22.0) | 299 (23.9) | 218 (23.7) | 311 (22.4) |
| Missing | 319 (13.8) | 18 (14.5) | 301 (13.8) | 7 (9.5) | 312 (13.9) | 148 (14.4) | 171 (13.3) | 113 (15.8) | 206 (12.9) | 145 (14.4) | 165 (13.2) | 139 (15.1) | 180 (12.9) |
| Body Mass Index (BMI, kg/m<sup>2</sup>) |  |  |  |  |  |  |  |  |  |  |  |  |  |
| Underweight (<18.5 kg/m<sup>2</sup>) | 34 (1.5) | 3 (2.4) | 31 (1.4) | 2 (2.7) | 32 (1.4) | 16 (1.6) | 18 (1.4) | 10 (1.4) | 24 (1.5) | 13 (1.3) | 20 (1.6) | 14 (1.5) | 20 (1.4) |
| Recommended weight (18.5 - < 25 kg/m<sup>2</sup>) | 776 (33.6) | 38 (30.6) | 738 (33.8) | 29 (39.2) | 747 (33.4) | 352 (34.3) | 424 (33.0) | 255 (35.6) | 521 (32.7) | 311 (30.8) | 447 (35.7) | 301 (32.7) | 475 (34.1) |
| Overweight (25 - < 30 kg/m<sup>2</sup>) | 663 (28.7) | 35 (28.2) | 627 (28.7) | 25 (33.8) | 638 (28.5) | 280 (27.3) | 383 (29.8) | 208 (29.0) | 455 (28.5) | 289 (28.6) | 359 (28.7) | 258 (28.0) | 405 (29.1) |
| Obesity (≥ 30 kg/m<sup>2</sup>) | 630 (27.3) | 34 (27.4) | 593 (27.2) | 12 (16.2) | 618 (27.6) | 278 (27.1) | 352 (27.4) | 166 (23.2) | 464 (29.1) | 297 (29.4) | 321 (25.6) | 247 (26.8) | 383 (27.5) |
| Missing | 208 (9.0) | 14 (11.3) | 194 (8.9) | 6 (8.1) | 202 (9.0) | 101 (9.8) | 107 (8.3) | 78 (10.9) | 130 (8.2) | 99 (9.8) | 105 (8.4) | 100 (10.9) | 108 (7.8) |
| Sleep medication use |  |  |  |  |  |  |  |  |  |  |  |  |  |
| Yes | 276 (11.9) | 8 (6.5) | 267 (12.2) | 6 (8.1) | 270 (12.1) | 128 (12.5) | 148 (11.5) | 99 (13.8) | 177 (11.1) | 141 (14.0) | 132 (10.5) | 118 (12.8) | 158 (11.4) |
| No | 2,001 (86.6) | 114 (91.9) | 1,884 (86.3) | 66 (89.2) | 1,935 (86.5) | 884 (86.1) | 1,117 (87.0) | 610 (85.1) | 1,391 (87.3) | 854 (84.6) | 1,100 (87.9) | 789 (85.8) | 1,212 (87.1) |
| Missing | 34 (1.5) | 2 (1.6) | 32 (1.5) | 2 (2.7) | 32 (1.4) | 15 (1.5) | 19 (1.5) | 8 (1.1) | 26 (1.6) | 14 (1.4) | 20 (1.6) | 13 (1.4) | 21 (1.5) |
| Physical activity<sup>9</sup> |  |  |  |  |  |  |  |  |  |  |  |  |  |
| Met physical activity guidelines | 350 (15.1) | 21 (16.9) | 329 (15.1) | 17 (23.0) | 333 (14.9) | 137 (13.3) | 213 (16.6) | 113 (15.8) | 237 (14.9) | 141 (14.0) | 199 (15.9) | 129 (14.0) | 221 (15.9) |
| Some physical activity | 1,795 (77.7) | 89 (71.8) | 1,702 (78.0) | 54 (73.0) | 1,741 (77.8) | 819 (79.7) | 976 (76.0) | 561 (78.2) | 1,234 (77.4) | 802 (79.5) | 956 (76.4) | 730 (79.3) | 1,065 (76.6) |
| No physical activity | 149 (6.4) | 9 (7.3) | 140 (6.4) | 3 (4.1) | 146 (6.5) | 61 (5.9) | 88 (6.9) | 36 (5.0) | 113 (7.1) | 60 (5.9) | 86 (6.9) | 52 (5.7) | 97 (7.0) |
| Missing | 17 (0.7) | 5 (4.0) | 12 (0.5) | 0 (0.0) | 17 (0.8) | 10 (1.0) | 7 (0.5) | 7 (1.0) | 10 (0.6) | 6 (0.6) | 11 (0.9) | 9 (1.0) | 8 (0.6) |
| ***Sleep health dimensions*** |  |  |  |  |  |  |  |  |  |  |  |  |  |
| Sleep duration |  |  |  |  |  |  |  |  |  |  |  |  |  |
| Short (< 7 hrs) | 792 (34.3) | 36 (29.0) | 754 (34.5) | 21 (28.4) | 771 (34.5) | 348 (33.9) | 444 (34.6) | 246 (34.3) | 546 (34.3) | 369 (36.6) | 405 (32.3) | 320 (34.8) | 472 (33.9) |
| Recommended (≥7 hrs) | 1,503 (65.0) | 88 (71.0) | 1,413 (64.7) | 52 (70.3) | 1,451 (64.9) | 672 (65.4) | 831 (64.7) | 467 (65.1) | 1,036 (65.0) | 635 (62.9) | 836 (66.8) | 595 (64.7) | 908 (65.3) |
| Missing | 16 (0.7) | 0 (0.0) | 16 (0.7) | 1 (1.4) | 15 (0.7) | 7 (0.7) | 9 (0.7) | 4 (0.6) | 12 (0.8) | 5 (0.5) | 11 (0.9) | 5 (0.5) | 11 (0.8) |
| Long sleep onset latency |  |  |  |  |  |  |  |  |  |  |  |  |  |
| Yes | 614 (26.6) | 35 (28.2) | 576 (26.4) | 14 (18.9) | 600 (26.8) | 277 (27.0) | 337 (26.2) | 203 (28.3) | 411 (25.8) | 271 (26.9) | 325 (26.0) | 255 (27.7) | 359 (25.8) |
| No | 1,681 (72.7) | 89 (71.8) | 1,591 (72.9) | 59 (79.7) | 1,622 (72.5) | 743 (72.3) | 938 (73.1) | 511 (71.3) | 1,170 (73.4) | 733 (72.6) | 916 (73.2) | 660 (71.7) | 1,021 (73.4) |
| Missing | 16 (0.7) | 0 (0.0) | 16 (0.7) | 1 (1.4) | 15 (0.7) | 7 (0.7) | 9 (0.7) | 3 (0.4) | 13 (0.8) | 5 (0.5) | 11 (0.9) | 5 (0.5) | 11 (0.8) |
| Sleep maintenance difficulty |  |  |  |  |  |  |  |  |  |  |  |  |  |
| Yes | 738 (31.9) | 36 (29.0) | 700 (32.1) | 25 (33.8) | 713 (31.9) | 346 (33.7) | 392 (30.5) | 243 (33.9) | 495 (31.1) | 307 (30.4) | 411 (32.8) | 301 (32.7) | 437 (31.4) |
| No | 1,539 (66.6) | 86 (69.4) | 1,451 (66.5) | 45 (60.8) | 1,494 (66.8) | 667 (64.9) | 872 (67.9) | 469 (65.4) | 1,070 (67.1) | 693 (68.7) | 817 (65.3) | 608 (66.1) | 931 (66.9) |
| Missing | 34 (1.5) | 2 (1.6) | 32 (1.5) | 4 (5.4) | 30 (1.3) | 14 (1.4) | 20 (1.6) | 5 (0.7) | 29 (1.8) | 9 (0.9) | 24 (1.9) | 11 (1.2) | 23 (1.7) |
| Daytime dysfunction |  |  |  |  |  |  |  |  |  |  |  |  |  |
| Yes | 32 (1.4) | 1 (0.8) | 31 (1.4) | 2 (2.7) | 30 (1.3) | 14 (1.4) | 18 (1.4) | 13 (1.8) | 19 (1.2) | 12 (1.2) | 20 (1.6) | 14 (1.5) | 18 (1.3) |
| No | 2,246 (97.2) | 121 (97.6) | 2,122 (97.2) | 70 (94.6) | 2,176 (97.3) | 998 (97.2) | 1,248 (97.2) | 695 (96.9) | 1,551 (97.3) | 984 (97.5) | 1,212 (96.8) | 895 (97.3) | 1,351 (97.1) |
| Missing | 33 (1.4) | 2 (1.6) | 30 (1.4) | 2 (2.7) | 31 (1.4) | 15 (1.5) | 18 (1.4) | 9 (1.3) | 24 (1.5) | 13 (1.3) | 20 (1.6) | 11 (1.2) | 22 (1.6) |
| Diagnosed insomnia |  |  |  |  |  |  |  |  |  |  |  |  |  |
| Yes | 54 (2.3) | 2 (1.6) | 51 (2.3) | 0 (0.0) | 54 (2.4) | 24 (2.3) | 30 (2.3) | 14 (2.0) | 40 (2.5) | 23 (2.3) | 29 (2.3) | 20 (2.2) | 34 (2.4) |
| No | 2,238 (96.8) | 122 (98.4) | 2,113 (96.8) | 72 (97.3) | 2,166 (96.8) | 995 (96.9) | 1,243 (96.8) | 700 (97.6) | 1,538 (96.5) | 980 (97.1) | 1,210 (96.6) | 894 (97.2) | 1,344 (96.6) |
| Missing | 19 (0.8) | 0 (0.0) | 19 (0.9) | 2 (2.7) | 17 (0.8) | 8 (0.8) | 11 (0.9) | 3 (0.4) | 16 (1.0) | 6 (0.6) | 13 (1.0) | 6 (0.7) | 13 (0.9) |
| Diagnosed sleep apnea |  |  |  |  |  |  |  |  |  |  |  |  |  |
| Yes | 283 (12.2) | 17 (13.7) | 266 (12.2) | 8 (10.8) | 275 (12.3) | 126 (12.3) | 157 (12.2) | 70 (9.8) | 213 (13.4) | 140 (13.9) | 137 (10.9) | 103 (11.2) | 180 (12.9) |
| No | 2,009 (86.9) | 107 (86.3) | 1,898 (86.9) | 64 (86.5) | 1,945 (86.9) | 893 (87.0) | 1,116 (86.9) | 644 (89.8) | 1,365 (85.6) | 863 (85.5) | 1,102 (88.0) | 811 (88.2) | 1,198 (86.1) |
| Missing | 19 (0.8) | 0 (0.0) | 19 (0.9) | 2 (2.7) | 17 (0.8) | 8 (0.8) | 11 (0.9) | 3 (0.4) | 16 (1.0) | 6 (0.6) | 13 (1.0) | 6 (0.7) | 13 (0.9) |
| Cumulative poor sleep score<sup>10</sup> |  |  |  |  |  |  |  |  |  |  |  |  |  |
| High | 257 (11.1) | 14 (11.3) | 241 (11.0) | 6 (8.1) | 251 (11.2) | 111 (10.8) | 146 (11.4) | 84 (11.7) | 173 (10.9) | 112 (11.1) | 139 (11.1) | 102 (11.1) | 155 (11.1) |
| Low | 2,039 (88.2) | 110 (88.7) | 1,927 (88.3) | 67 (90.5) | 1,972 (88.2) | 909 (88.5) | 1,130 (88.0) | 630 (87.9) | 1,409 (88.4) | 892 (88.4) | 1,103 (88.1) | 813 (88.4) | 1,226 (88.1) |
| Missing | 15 (0.6) | 0 (0.0) | 15 (0.7) | 1 (1.4) | 14 (0.6) | 7 (0.7) | 8 (0.6) | 3 (0.4) | 12 (0.8) | 5 (0.5) | 10 (0.8) | 5 (0.5) | 10 (0.7) |
| Latent class of multidimensional sleep<sup>11,12</sup> |  |  |  |  |  |  |  |  |  |  |  |  |  |
| Favorable sleep | 1,905 (82.83) | 105 (84.0) | 1,799 (82.9) | 64 (86.4) | 1,842 (82.7) | 848 (83.1) | 1,057 (82.6) | 581 (81.1) | 1,324 (83.6) | 832 (82.8) | 1,034 (83.1) | 756 (82.5) | 1,149 (83.0) |
| Poor sleep | 395 (17.17) | 20 (16.0) | 372 (17.1) | 10 (13.6) | 385 (17.3) | 172 (16.9) | 223 (17.4) | 136 (18.9) | 259 (16.4) | 173 (17.2) | 211 (16.9) | 160 (17.5) | 235 (17.0) |
| **Duplex/Triplex or Row/Town house<sup>14</sup>** |  |  |  |  |  |  |  |  |  |  |  |  |  |
| **Characteristic** | **Total** | **Heating<sup>2</sup>** |  | **Cooling<sup>3</sup>** |  | **Moisture, mildew, or mold<sup>4</sup>** |  | **Renovations/<br>repairs for anything other than moisture<sup>5</sup>** |  | **Pests<sup>6</sup>** |  | **Adverse housing conditions<sup>7</sup>** |  |
|  |  | **No** | **Yes** | **No** | **Yes** | **Yes** | **No** | **Yes** | **No** | **Yes** | **No** | **High** | **Low** |
| Total | 290 (9.5) | 24 (8.3) | 265 (91.7) | 15 (5.2) | 275 (94.8) | 114 (39.3) | 176 (60.7) | 70 (24.1) | 220 (75.9) | 106 (38.8) | 167 (61.2) | 88 (30.3) | 202 (69.7) |
| ***Sociodemographic characteristics*** |  |  |  |  |  |  |  |  |  |  |  |  |  |
| Age (years) | 48.7 ± 15.4 | 46.4 ± 17.3 | 49.0 ± 15.3 | 37.4 ± 11.7 | 49.4 ± 15.4 | 47.8 ± 13.9 | 49.4 ± 16.4 | 44.1 ± 14.6 | 50.2 ± 15.4 | 50.5 ± 15.2 | 48.5 ± 15.5 | 45.8 ± 14.4 | 50.0 ± 15.7 |
| Sex |  |  |  |  |  |  |  |  |  |  |  |  |  |
| Men | 67 (23.1) | 8 (33.3) | 58 (21.9) | 3 (20.0) | 64 (23.3) | 21 (18.4) | 46 (26.1) | 16 (22.9) | 51 (23.2) | 26 (24.5) | 38 (22.8) | 18 (20.5) | 49 (24.3) |
| Women | 222 (76.6) | 16 (66.7) | 206 (77.7) | 12 (80.0) | 210 (76.4) | 93 (81.6) | 129 (73.3) | 53 (75.7) | 169 (76.8) | 80 (75.5) | 128 (76.6) | 70 (79.5) | 152 (75.2) |
| Missing | 1 (0.3) | 0 (0.0) | 1 (0.4) | 0 (0.0) | 1 (0.4) | 0 (0.0) | 1 (0.6) | 1 (1.4) | 0 (0.0) | 0 (0.0) | 1 (0.6) | 0 (0.0) | 1 (0.5) |
| Race and ethnicity |  |  |  |  |  |  |  |  |  |  |  |  |  |
| Hispanic or Latino | 13 (4.5) | 3 (12.5) | 10 (3.8) | 2 (13.3) | 11 (4.0) | 4 (3.5) | 9 (5.1) | 3 (4.3) | 10 (4.5) | 5 (4.7) | 7 (4.2) | 5 (5.7) | 8 (4.0) |
| Non-Hispanic Black | 54 (18.6) | 1 (4.2) | 52 (19.6) | 0 (0.0) | 54 (19.6) | 22 (19.3) | 32 (18.2) | 13 (18.6) | 41 (18.6) | 29 (27.4) | 20 (12.0) | 20 (22.7) | 34 (16.8) |
| Non-Hispanic White | 205 (70.7) | 17 (70.8) | 188 (70.9) | 12 (80.0) | 193 (70.2) | 83 (72.8) | 122 (69.3) | 47 (67.1) | 158 (71.8) | 68 (64.2) | 127 (76.0) | 56 (63.6) | 149 (73.8) |
| Another race and ethnicity | 17 (5.9) | 3 (12.5) | 14 (5.3) | 1 (6.7) | 16 (5.8) | 5 (4.4) | 12 (6.8) | 6 (8.6) | 11 (5.0) | 4 (3.8) | 12 (7.2) | 7 (8.0) | 10 (5.0) |
| Missing | 1 (0.3) | 0 (0.0) | 1 (0.4) | 0 (0.0) | 1 (0.4) | 0 (0.0) | 1 (0.6) | 1 (1.4) | 0 (0.0) | 0 (0.0) | 1 (0.6) | 0 (0.0) | 1 (0.5) |
| Educational attainment |  |  |  |  |  |  |  |  |  |  |  |  |  |
| ≤ High School/GED | 15 (5.2) | 1 (4.2) | 14 (5.3) | 0 (0.0) | 15 (5.5) | 3 (2.6) | 12 (6.8) | 5 (7.1) | 10 (4.5) | 5 (4.7) | 9 (5.4) | 4 (4.5) | 11 (5.4) |
| Some college/technical or vocational degree | 47 (16.2) | 2 (8.3) | 45 (17.0) | 1 (6.7) | 46 (16.7) | 15 (13.2) | 32 (18.2) | 6 (8.6) | 41 (18.6) | 21 (19.8) | 24 (14.4) | 11 (12.5) | 36 (17.8) |
| ≥ Bachelor’s degree | 200 (69.0) | 16 (66.7) | 184 (69.4) | 9 (60.0) | 191 (69.5) | 83 (72.8) | 117 (66.5) | 50 (71.4) | 150 (68.2) | 70 (66.0) | 118 (70.7) | 60 (68.2) | 140 (69.3) |
| Missing | 28 (9.7) | 5 (20.8) | 22 (8.3) | 5 (33.3) | 23 (8.4) | 13 (11.4) | 15 (8.5) | 9 (12.9) | 19 (8.6) | 10 (9.4) | 16 (9.6) | 13 (14.8) | 15 (7.4) |
| Annual household income |  |  |  |  |  |  |  |  |  |  |  |  |  |
| <\$20,000 - \$49,999 | 107 (36.9) | 9 (37.5) | 98 (37.0) | 7 (46.7) | 100 (36.4) | 44 (38.6) | 63 (35.8) | 22 (31.4) | 85 (38.6) | 35 (33.0) | 63 (37.7) | 33 (37.5) | 74 (36.6) |
| \$50,0000 - \$79,999 | 79 (27.2) | 2 (8.3) | 77 (29.1) | 1 (6.7) | 78 (28.4) | 34 (29.8) | 45 (25.6) | 20 (28.6) | 59 (26.8) | 33 (31.1) | 43 (25.7) | 23 (26.1) | 56 (27.7) |
| ≥ \$80,000 | 70 (24.1) | 8 (33.3) | 62 (23.4) | 2 (13.3) | 68 (24.7) | 21 (18.4) | 49 (27.8) | 19 (27.1) | 51 (23.2) | 24 (22.6) | 43 (25.7) | 18 (20.5) | 52 (25.7) |
| Missing | 34 (11.7) | 5 (20.8) | 28 (10.6) | 5 (33.3) | 29 (10.5) | 15 (13.2) | 19 (10.8) | 9 (12.9) | 25 (11.4) | 14 (13.2) | 18 (10.8) | 14 (15.9) | 20 (9.9) |
| ***Residential characteristics*** |  |  |  |  |  |  |  |  |  |  |  |  |  |
| Urbanicity/Rurality of current residence |  |  |  |  |  |  |  |  |  |  |  |  |  |
| Urban | 122 (42.1) | 15 (62.5) | 107 (40.4) | 9 (60.0) | 113 (41.1) | 54 (47.4) | 68 (38.6) | 28 (40.0) | 94 (42.7) | 44 (41.5) | 71 (42.5) | 40 (45.5) | 82 (40.6) |
| Suburban | 104 (35.9) | 1 (4.2) | 102 (38.5) | 1 (6.7) | 103 (37.5) | 35 (30.7) | 69 (39.2) | 25 (35.7) | 79 (35.9) | 36 (34.0) | 62 (37.1) | 23 (26.1) | 81 (40.1) |
| Small town | 55 (19.0) | 6 (25.0) | 49 (18.5) | 4 (26.7) | 51 (18.5) | 20 (17.5) | 35 (19.9) | 15 (21.4) | 40 (18.2) | 18 (17.0) | 33 (19.8) | 20 (22.7) | 35 (17.3) |
| Rural | 4 (1.4) | 2 (8.3) | 2 (0.8) | 0 (0.0) | 4 (1.5) | 3 (2.6) | 1 (0.6) | 1 (1.4) | 3 (1.4) | 3 (2.8) | 1 (0.6) | 3 (3.4) | 1 (0.5) |
| Other residence location | 3 (1.0) | 0 (0.0) | 3 (1.1) | 1 (6.7) | 2 (0.7) | 2 (1.8) | 1 (0.6) | 1 (1.4) | 2 (0.9) | 3 (2.8) | 0 (0.0) | 2 (2.3) | 1 (0.5) |
| Missing | 2 (0.7) | 0 (0.0) | 2 (0.8) | 0 (0.0) | 2 (0.7) | 0 (0.0) | 2 (1.1) | 0 (0.0) | 2 (0.9) | 2 (1.9) | 0 (0.0) | 0 (0.0) | 2 (1.0) |
| Duration of residency (months) | 91.5 ± 96.9 | 105.3± 125.7 | 90.4 ± 94.1 | 49.2 ± 91.6 | 93.9 ± 96.8 | 117.7 ± 113.2 | 74.6 ± 80.7 | 77.6 ± 108.2 | 96.1 ± 92.7 | 107.8 ± 99.4 | 86.4 ± 96.4 | 98.3 ± 110.7 | 88.5 ± 90.3 |
| ***Health behaviors and clinical characteristics*** |  |  |  |  |  |  |  |  |  |  |  |  |  |
| Current smoking |  |  |  |  |  |  |  |  |  |  |  |  |  |
| Yes | 23 (7.9) | 2 (8.3) | 21 (7.9) | 0 (0.0) | 23 (8.4) | 8 (7.0) | 15 (8.5) | 5 (7.1) | 18 (8.2) | 8 (7.5) | 12 (7.2) | 4 (4.5) | 19 (9.4) |
| No | 240 (82.8) | 17 (70.8) | 222 (83.8) | 10 (66.7) | 230 (83.6) | 93 (81.6) | 147 (83.5) | 57 (81.4) | 183 (83.2) | 89 (84.0) | 139 (83.2) | 72 (81.8) | 168 (83.2) |
| Missing | 27 (9.3) | 5 (20.8) | 22 (8.3) | 5 (33.3) | 22 (8.0) | 13 (11.4) | 14 (8.0) | 8 (11.4) | 19 (8.6) | 9 (8.5) | 16 (9.6) | 12 (13.6) | 15 (7.4) |
| Current alcohol use |  |  |  |  |  |  |  |  |  |  |  |  |  |
| Yes | 179 (61.7) | 16 (66.7) | 163 (61.5) | 9 (60.0) | 170 (61.8) | 63 (55.3) | 116 (65.9) | 41 (58.6) | 138 (62.7) | 64 (60.4) | 106 (63.5) | 49 (55.7) | 130 (64.4) |
| No | 67 (23.1) | 2 (8.3) | 64 (24.2) | 1 (6.7) | 66 (24.0) | 31 (27.2) | 36 (20.5) | 16 (22.9) | 51 (23.2) | 28 (26.4) | 35 (21.0) | 21 (23.9) | 46 (22.8) |
| Missing | 44 (15.2) | 6 (25.0) | 38 (14.3) | 5 (33.3) | 39 (14.2) | 20 (17.5) | 24 (13.6) | 13 (18.6) | 31 (14.1) | 14 (13.2) | 26 (15.6) | 18 (20.5) | 26 (12.9) |
| Body Mass Index (BMI, kg/m<sup>2</sup>) |  |  |  |  |  |  |  |  |  |  |  |  |  |
| Underweight (<18.5 kg/m<sup>2</sup>) | 1 (0.3) | 0 (0.0) | 1 (0.4) | 0 (0.0) | 1 (0.4) | 0 (0.0) | 1 (0.6) | 0 (0.0) | 1 (0.5) | 0 (0.0) | 1 (0.6) | 0 (0.0) | 1 (0.5) |
| Recommended weight (18.5 - < 25 kg/m<sup>2</sup>) | 109 (37.6) | 8 (33.3) | 101 (38.1) | 7 (46.7) | 102 (37.1) | 41 (36.0) | 68 (38.6) | 30 (42.9) | 79 (35.9) | 43 (40.6) | 61 (36.5) | 33 (37.5) | 76 (37.6) |
| Overweight (25 - < 30 kg/m<sup>2</sup>) | 79 (27.2) | 8 (33.3) | 70 (26.4) | 2 (13.3) | 77 (28.0) | 25 (21.9) | 54 (30.7) | 20 (28.6) | 59 (26.8) | 29 (27.4) | 46 (27.5) | 23 (26.1) | 56 (27.7) |
| Obesity (≥ 30 kg/m<sup>2</sup>) | 72 (24.8) | 3 (12.5) | 69 (26.0) | 1 (6.7) | 71 (25.8) | 34 (29.8) | 38 (21.6) | 12 (17.1) | 60 (27.3) | 24 (22.6) | 42 (25.1) | 20 (22.7) | 52 (25.7) |
| Missing | 29 (10.0) | 5 (20.8) | 24 (9.1) | 5 (33.3) | 24 (8.7) | 14 (12.3) | 15 (8.5) | 8 (11.4) | 21 (9.5) | 10 (9.4) | 17 (10.2) | 12 (13.6) | 17 (8.4) |
| Sleep medication use |  |  |  |  |  |  |  |  |  |  |  |  |  |
| Yes | 31 (10.7) | 1 (4.2) | 30 (11.3) | 1 (6.7) | 30 (10.9) | 13 (11.4) | 18 (10.2) | 9 (12.9) | 22 (10.0) | 13 (12.3) | 17 (10.2) | 9 (10.2) | 22 (10.9) |
| No | 259 (89.3) | 23 (95.8) | 235 (88.7) | 14 (93.3) | 245 (89.1) | 101 (88.6) | 158 (89.8) | 61 (87.1) | 198 (90.0) | 93 (87.7) | 150 (89.8) | 79 (89.8) | 180 (89.1) |
| Missing | 0 (0.0) | 0 (0.0) | 0 (0.0) | 0 (0.0) | 0 (0.0) | 0 (0.0) | 0 (0.0) | 0 (0.0) | 0 (0.0) | 0 (0.0) | 0 (0.0) | 0 (0.0) | 0 (0.0) |
| Physical activity<sup>9</sup> |  |  |  |  |  |  |  |  |  |  |  |  |  |
| Met physical activity guidelines | 52 (17.9) | 4 (16.7) | 48 (18.1) | 4 (26.7) | 48 (17.5) | 20 (17.5) | 32 (18.2) | 14 (20.0) | 38 (17.3) | 17 (16.0) | 31 (18.6) | 15 (17.0) | 37 (18.3) |
| Some physical activity | 217 (74.8) | 19 (79.2) | 197 (74.3) | 11 (73.3) | 206 (74.9) | 90 (78.9) | 127 (72.2) | 54 (77.1) | 163 (74.1) | 81 (76.4) | 125 (74.9) | 69 (78.4) | 148 (73.3) |
| No physical activity | 21 (7.2) | 1 (4.2) | 20 (7.5) | 0 (0.0) | 21 (7.6) | 4 (3.5) | 17 (9.7) | 2 (2.9) | 19 (8.6) | 8 (7.5) | 11 (6.6) | 4 (4.5) | 17 (8.4) |
| Missing | 0 (0.0) | 0 (0.0) | 0 (0.0) | 0 (0.0) | 0 (0.0) | 0 (0.0) | 0 (0.0) | 0 (0.0) | 0 (0.0) | 0 (0.0) | 0 (0.0) | 0 (0.0) | 0 (0.0) |
| ***Sleep health dimensions*** |  |  |  |  |  |  |  |  |  |  |  |  |  |
| Sleep duration |  |  |  |  |  |  |  |  |  |  |  |  |  |
| Short (< 7 hrs) | 131 (45.2) | 9 (37.5) | 122 (46.0) | 6 (40.0) | 125 (45.5) | 56 (49.1) | 75 (42.6) | 34 (48.6) | 97 (44.1) | 55 (51.9) | 70 (41.9) | 48 (54.5) | 83 (41.1) |
| Recommended (≥7 hrs) | 158 (54.5) | 15 (62.5) | 142 (53.6) | 9 (60.0) | 149 (54.2) | 58 (50.9) | 100 (56.8) | 36 (51.4) | 122 (55.5) | 51 (48.1) | 97 (58.1) | 40 (45.5) | 118 (58.4) |
| Missing | 1 (0.3) | 0 (0.0) | 1 (0.4) | 0 (0.0) | 1 (0.4) | 0 (0.0) | 1 (0.6) | 0 (0.0) | 1 (0.5) | 0 (0.0) | 0 (0.0) | 0 (0.0) | 1 (0.5) |
| Long sleep onset latency |  |  |  |  |  |  |  |  |  |  |  |  |  |
| Yes | 104 (35.9) | 8 (33.3) | 96 (36.2) | 5 (33.3) | 99 (36.0) | 46 (40.4) | 58 (33.0) | 25 (35.7) | 79 (35.9) | 42 (39.6) | 55 (32.9) | 38 (43.2) | 66 (32.7) |
| No | 186 (64.1) | 16 (66.7) | 169 (63.8) | 10 (66.7) | 176 (64.0) | 68 (59.6) | 118 (67.0) | 45 (64.3) | 141 (64.1) | 64 (60.4) | 112 (67.1) | 50 (56.8) | 136 (67.3) |
| Missing | 0 (0.0) | 0 (0.0) | 0 (0.0) | 0 (0.0) | 0 (0.0) | 0 (0.0) | 0 (0.0) | 0 (0.0) | 0 (0.0) | 0 (0.0) | 0 (0.0) | 0 (0.0) | 0 (0.0) |
| Sleep maintenance difficulty |  |  |  |  |  |  |  |  |  |  |  |  |  |
| Yes | 101 (34.8) | 7 (29.2) | 94 (35.5) | 4 (26.7) | 97 (35.3) | 47 (41.2) | 54 (30.7) | 26 (37.1) | 75 (34.1) | 38 (35.8) | 59 (35.3) | 35 (39.8) | 66 (32.7) |
| No | 186 (64.1) | 17 (70.8) | 168 (63.4) | 11 (73.3) | 175 (63.6) | 65 (57.0) | 121 (68.8) | 44 (62.9) | 142 (64.5) | 66 (62.3) | 107 (64.1) | 52 (59.1) | 134 (66.3) |
| Missing | 3 (1.0) | 0 (0.0) | 3 (1.1) | 0 (0.0) | 3 (1.1) | 2 (1.8) | 1 (0.6) | 0 (0.0) | 3 (1.4) | 2 (1.9) | 1 (0.6) | 1 (1.1) | 2 (1.0) |
| Daytime dysfunction |  |  |  |  |  |  |  |  |  |  |  |  |  |
| Yes | 4 (1.4) | 0 (0.0) | 4 (1.5) | 0 (0.0) | 4 (1.5) | 3 (2.6) | 1 (0.6) | 1 (1.4) | 3 (1.4) | 1 (0.9) | 3 (1.8) | 1 (1.1) | 3 (1.5) |
| No | 282 (97.2) | 23 (95.8) | 258 (97.4) | 15 (100.0) | 267 (97.1) | 109 (95.6) | 173 (98.3) | 69 (98.6) | 213 (96.8) | 103 (97.2) | 162 (97.0) | 86 (97.7) | 196 (97.0) |
| Missing | 4 (1.4) | 1 (4.2) | 3 (1.1) | 0 (0.0) | 4 (1.5) | 2 (1.8) | 2 (1.1) | 0 (0.0) | 4 (1.8) | 2 (1.9) | 2 (1.2) | 1 (1.1) | 3 (1.5) |
| Diagnosed insomnia |  |  |  |  |  |  |  |  |  |  |  |  |  |
| Yes | 10 (3.4) | 0 (0.0) | 10 (3.8) | 0 (0.0) | 10 (3.6) | 5 (4.4) | 5 (2.8) | 3 (4.3) | 7 (3.2) | 5 (4.7) | 5 (3.0) | 4 (4.5) | 6 (3.0) |
| No | 279 (96.2) | 24 (100.0) | 254 (95.8) | 15 (100.0) | 264 (96.0) | 108 (94.7) | 171 (97.2) | 67 (95.7) | 212 (96.4) | 100 (94.3) | 162 (97.0) | 83 (94.3) | 196 (97.0) |
| Missing | 1 (0.3) | 0 (0.0) | 1 (0.4) | 0 (0.0) | 1 (0.4) | 1 (0.9) | 0 (0.0) | 0 (0.0) | 1 (0.5) | 1 (0.9) | 0 (0.0) | 1 (1.1) | 0 (0.0) |
| Diagnosed sleep apnea |  |  |  |  |  |  |  |  |  |  |  |  |  |
| Yes | 30 (10.3) | 3 (12.5) | 27 (10.2) | 0 (0.0) | 30 (10.9) | 11 (9.6) | 19 (10.8) | 5 (7.1) | 25 (11.4) | 11 (10.4) | 19 (11.4) | 7 (8.0) | 23 (11.4) |
| No | 259 (89.3) | 21 (87.5) | 237 (89.4) | 15 (100.0) | 244 (88.7) | 102 (89.5) | 157 (89.2) | 65 (92.9) | 194 (88.2) | 94 (88.7) | 148 (88.6) | 80 (90.9) | 179 (88.6) |
| Missing | 1 (0.3) | 0 (0.0) | 1 (0.4) | 0 (0.0) | 1 (0.4) | 1 (0.9) | 0 (0.0) | 0 (0.0) | 1 (0.5) | 1 (0.9) | 0 (0.0) | 1 (1.1) | 0 (0.0) |
| Cumulative poor sleep score<sup>10</sup> |  |  |  |  |  |  |  |  |  |  |  |  |  |
| High | 44 (15.2) | 2 (8.3) | 42 (15.8) | 2 (13.3) | 42 (15.3) | 21 (18.4) | 23 (13.1) | 12 (17.1) | 32 (14.5) | 20 (18.9) | 22 (13.2) | 18 (20.5) | 26 (12.9) |
| Low | 246 (84.8) | 22 (91.7) | 223 (84.2) | 13 (86.7) | 233 (84.7) | 93 (81.6) | 153 (86.9) | 58 (82.9) | 188 (85.5) | 86 (81.1) | 145 (86.8) | 70 (79.5) | 176 (87.1) |
| Missing | 0 (0.0) | 0 (0.0) | 0 (0.0) | 0 (0.0) | 0 (0.0) | 0 (0.0) | 0 (0.0) | 0 (0.0) | 0 (0.0) | 0 (0.0) | 0 (0.0) | 0 (0.0) | 0 (0.0) |
| Latent class of multidimensional sleep<sup>11,12</sup> |  |  |  |  |  |  |  |  |  |  |  |  |  |
| Favorable sleep | 216 (74.34) | 19 (79.2) | 196 (73.8) | 12 (80.1) | 204 (74.0) | 79 (69.2) | 137 (77.7) | 50 (71.4) | 166 (75.3) | 72 (67.9) | 130 (77.6) | 58 (65.9) | 158 (78.0) |
| Poor sleep | 75 (25.66) | 5 (20.8) | 70 (26.2) | 3 (19.9) | 72 (26.0) | 35 (30.8) | 39 (22.3) | 20 (28.6) | 55 (24.7) | 34 (32.1) | 38 (22.4) | 30 (34.1) | 45 (22.0) |
| **Mobile home/Trailer<sup>15</sup>** |  |  |  |  |  |  |  |  |  |  |  |  |  |
| **Characteristic** | **Total** | **Heating<sup>2</sup>** |  | **Cooling<sup>3</sup>** |  | **Moisture, mildew, or mold<sup>4</sup>** |  | **Renovations/<br>repairs for anything other than moisture<sup>5</sup>** |  | **Pests<sup>6</sup>** |  | **Adverse housing conditions<sup>7</sup>** |  |
|  |  | **No** | **Yes** | **No** | **Yes** | **Yes** | **No** | **Yes** | **No** | **Yes** | **No** | **High** | **Low** |
| Total | 83 (2.7) | 4 (4.8) | 79 (95.2) | 2 (2.4) | 81 (97.6) | 41 (49.4) | 42 (50.6) | 11 (13.3) | 72 (86.7) | 30 (36.6) | 52 (63.4) | 23 (27.7) | 60 (72.3) |
| ***Sociodemographic characteristics*** |  |  |  |  |  |  |  |  |  |  |  |  |  |
| Age (years) | 53.6 ± 12.1 | 48.6 ± 18.1 | 53.8 ± 11.9 | 36.7 ± 18.2 | 54.0 ± 11.8 | 53.7 ± 11.6 | 53.5 ± 12.8 | 53.6 ± 9.7 | 53.5 ± 12.5 | 53.6 ± 11.9 | 54.1 ± 11.9 | 53.5 ± 11.6 | 53.6 ± 12.4 |
| Sex |  |  |  |  |  |  |  |  |  |  |  |  |  |
| Men | 17 (20.5) | 1 (25.0) | 16 (20.3) | 2 (100.0) | 15 (18.5) | 2 (4.9) | 15 (35.7) | 3 (27.3) | 14 (19.4) | 7 (23.3) | 9 (17.3) | 4 (17.4) | 13 (21.7) |
| Women | 66 (79.5) | 3 (75.0) | 63 (79.7) | 0 (0.0) | 66 (81.5) | 39 (95.1) | 27 (64.3) | 8 (72.7) | 58 (80.6) | 23 (76.7) | 43 (82.7) | 19 (82.6) | 47 (78.3) |
| Missing | 0 (0.0) | 0 (0.0) | 0 (0.0) | 0 (0.0) | 0 (0.0) | 0 (0.0) | 0 (0.0) | 0 (0.0) | 0 (0.0) | 0 (0.0) | 0 (0.0) | 0 (0.0) | 0 (0.0) |
| Race and ethnicity |  |  |  |  |  |  |  |  |  |  |  |  |  |
| Hispanic or Latino | 2 (2.4) | 0 (0.0) | 2 (2.5) | 0 (0.0) | 2 (2.5) | 0 (0.0) | 2 (4.8) | 2 (18.2) | 0 (0.0) | 1 (3.3) | 1 (1.9) | 1 (4.3) | 1 (1.7) |
| Non-Hispanic Black | 12 (14.5) | 1 (25.0) | 11 (13.9) | 1 (50.0) | 11 (13.6) | 4 (9.8) | 8 (19.0) | 2 (18.2) | 10 (13.9) | 4 (13.3) | 7 (13.5) | 3 (13.0) | 9 (15.0) |
| Non-Hispanic White | 60 (72.3) | 2 (50.0) | 58 (73.4) | 1 (50.0) | 59 (72.8) | 31 (75.6) | 29 (69.0) | 4 (36.4) | 56 (77.8) | 22 (73.3) | 38 (73.1) | 14 (60.9) | 46 (76.7) |
| Another race and ethnicity | 9 (10.8) | 1 (25.0) | 8 (10.1) | 0 (0.0) | 9 (11.1) | 6 (14.6) | 3 (7.1) | 3 (27.3) | 6 (8.3) | 3 (10.0) | 6 (11.5) | 5 (21.7) | 4 (6.7) |
| Missing | 0 (0.0) | 0 (0.0) | 0 (0.0) | 0 (0.0) | 0 (0.0) | 0 (0.0) | 0 (0.0) | 0 (0.0) | 0 (0.0) | 0 (0.0) | 0 (0.0) | 0 (0.0) | 0 (0.0) |
| Educational attainment |  |  |  |  |  |  |  |  |  |  |  |  |  |
| ≤ High School/GED | 17 (20.5) | 1 (25.0) | 16 (20.3) | 1 (50.0) | 16 (19.8) | 8 (19.5) | 9 (21.4) | 0 (0.0) | 17 (23.6) | 8 (26.7) | 9 (17.3) | 4 (17.4) | 13 (21.7) |
| Some college/technical or vocational degree | 36 (43.4) | 3 (75.0) | 33 (41.8) | 1 (50.0) | 35 (43.2) | 18 (43.9) | 18 (42.9) | 6 (54.5) | 30 (41.7) | 12 (40.0) | 23 (44.2) | 12 (52.2) | 24 (40.0) |
| ≥ Bachelor’s degree | 23 (27.7) | 0 (0.0) | 23 (29.1) | 0 (0.0) | 23 (28.4) | 9 (22.0) | 14 (33.3) | 1 (9.1) | 22 (30.6) | 7 (23.3) | 16 (30.8) | 2 (8.7) | 21 (35.0) |
| Missing | 7 (8.4) | 0 (0.0) | 7 (8.9) | 0 (0.0) | 7 (8.6) | 6 (14.6) | 1 (2.4) | 4 (36.4) | 3 (4.2) | 3 (10.0) | 4 (7.7) | 5 (21.7) | 2 (3.3) |
| Annual household income |  |  |  |  |  |  |  |  |  |  |  |  |  |
| <\$20,000 - \$49,999 | 51 (61.4) | 3 (75.0) | 48 (60.8) | 2 (100.0) | 49 (60.5) | 27 (65.9) | 24 (57.1) | 5 (45.5) | 46 (63.9) | 16 (53.3) | 34 (65.4) | 12 (52.2) | 39 (65.0) |
| \$50,0000 - \$79,999 | 18 (21.7) | 1 (25.0) | 17 (21.5) | 0 (0.0) | 18 (22.2) | 4 (9.8) | 14 (33.3) | 2 (18.2) | 16 (22.2) | 9 (30.0) | 9 (17.3) | 5 (21.7) | 13 (21.7) |
| ≥ \$80,000 | 7 (8.4) | 0 (0.0) | 7 (8.9) | 0 (0.0) | 7 (8.6) | 4 (9.8) | 3 (7.1) | 0 (0.0) | 7 (9.7) | 2 (6.7) | 5 (9.6) | 1 (4.3) | 6 (10.0) |
| Missing | 7 (8.4) | 0 (0.0) | 7 (8.9) | 0 (0.0) | 7 (8.6) | 6 (14.6) | 1 (2.4) | 4 (36.4) | 3 (4.2) | 3 (10.0) | 4 (7.7) | 5 (21.7) | 2 (3.3) |
| ***Residential characteristics*** |  |  |  |  |  |  |  |  |  |  |  |  |  |
| Urbanicity/Rurality of current residence |  |  |  |  |  |  |  |  |  |  |  |  |  |
| Urban |  |  |  |  |  |  |  |  |  |  |  |  |  |
| Suburban | 6 (7.2) | 0 (0.0) | 6 (7.6) | 1 (50.0) | 5 (6.2) | 1 (2.4) | 5 (11.9) | 0 (0.0) | 6 (8.3) | 4 (13.3) | 2 (3.8) | 0 (0.0) | 6 (10.0) |
| Small town | 10 (12.0) | 1 (25.0) | 9 (11.4) | 0 (0.0) | 10 (12.3) | 4 (9.8) | 6 (14.3) | 1 (9.1) | 9 (12.5) | 3 (10.0) | 7 (13.5) | 2 (8.7) | 8 (13.3) |
| Rural | 24 (28.9) | 2 (50.0) | 22 (27.8) | 0 (0.0) | 24 (29.6) | 15 (36.6) | 9 (21.4) | 4 (36.4) | 20 (27.8) | 9 (30.0) | 15 (28.8) | 9 (39.1) | 15 (25.0) |
| Other residence location | 43 (51.8) | 1 (25.0) | 42 (53.2) | 1 (50.0) | 42 (51.9) | 21 (51.2) | 22 (52.4) | 6 (54.5) | 37 (51.4) | 14 (46.7) | 28 (53.8) | 12 (52.2) | 31 (51.7) |
| Missing | 0 (0.0) | 0 (0.0) | 0 (0.0) | 0 (0.0) | 0 (0.0) | 0 (0.0) | 0 (0.0) | 0 (0.0) | 0 (0.0) | 0 (0.0) | 0 (0.0) | 0 (0.0) | 0 (0.0) |
| Duration of residency (months) | 184.9 ± 150.2 | 179.5 ± 203.1 | 185.2 ± 148.7 | 160.0 ± 185.3 | 185.6 ± 150.6 | 201.9 ± 168.8 | 168.7 ± 130.1 | 243.0 ± 271.1 | 175.7 ± 121.5 | 146.6 ± 128.6 | 209.2 ± 157.3 | 211.2 ± 219.9 | 175.6 ± 117.1 |
| ***Health behaviors and clinical characteristics*** |  |  |  |  |  |  |  |  |  |  |  |  |  |
| Current smoking |  |  |  |  |  |  |  |  |  |  |  |  |  |
| Yes | 18 (21.7) | 2 (50.0) | 16 (20.3) | 1 (50.0) | 17 (21.0) | 10 (24.4) | 8 (19.0) | 1 (9.1) | 17 (23.6) | 6 (20.0) | 11 (21.2) | 6 (26.1) | 12 (20.0) |
| No | 57 (68.7) | 2 (50.0) | 55 (69.6) | 1 (50.0) | 56 (69.1) | 25 (61.0) | 32 (76.2) | 5 (45.5) | 52 (72.2) | 20 (66.7) | 37 (71.2) | 11 (47.8) | 46 (76.7) |
| Missing | 8 (9.6) | 0 (0.0) | 8 (10.1) | 0 (0.0) | 8 (9.9) | 6 (14.6) | 2 (4.8) | 5 (45.5) | 3 (4.2) | 4 (13.3) | 4 (7.7) | 6 (26.1) | 2 (3.3) |
| Current alcohol use |  |  |  |  |  |  |  |  |  |  |  |  |  |
| Yes | 29 (34.9) | 1 (25.0) | 28 (35.4) | 2 (100.0) | 27 (33.3) | 11 (26.8) | 18 (42.9) | 3 (27.3) | 26 (36.1) | 12 (40.0) | 16 (30.8) | 8 (34.8) | 21 (35.0) |
| No | 40 (48.2) | 2 (50.0) | 38 (48.1) | 0 (0.0) | 40 (49.4) | 22 (53.7) | 18 (42.9) | 4 (36.4) | 36 (50.0) | 13 (43.3) | 27 (51.9) | 9 (39.1) | 31 (51.7) |
| Missing | 14 (16.9) | 1 (25.0) | 13 (16.5) | 0 (0.0) | 14 (17.3) | 8 (19.5) | 6 (14.3) | 4 (36.4) | 10 (13.9) | 5 (16.7) | 9 (17.3) | 6 (26.1) | 8 (13.3) |
| Body Mass Index (BMI, kg/m<sup>2</sup>) |  |  |  |  |  |  |  |  |  |  |  |  |  |
| Underweight (<18.5 kg/m<sup>2</sup>) | 0 (0.0) | 0 (0.0) | 0 (0.0) | 0 (0.0) | 0 (0.0) | 0 (0.0) | 0 (0.0) | 0 (0.0) | 0 (0.0) | 0 (0.0) | 0 (0.0) | 0 (0.0) | 0 (0.0) |
| Recommended weight (18.5 - < 25 kg/m<sup>2</sup>) | 11 (13.3) | 0 (0.0) | 11 (13.9) | 0 (0.0) | 11 (13.6) | 5 (12.2) | 6 (14.3) | 1 (9.1) | 10 (13.9) | 4 (13.3) | 7 (13.5) | 2 (8.7) | 9 (15.0) |
| Overweight (25 - < 30 kg/m<sup>2</sup>) | 16 (19.3) | 0 (0.0) | 16 (20.3) | 0 (0.0) | 16 (19.8) | 7 (17.1) | 9 (21.4) | 2 (18.2) | 14 (19.4) | 7 (23.3) | 9 (17.3) | 4 (17.4) | 12 (20.0) |
| Obesity (≥ 30 kg/m<sup>2</sup>) | 47 (56.6) | 4 (100.0) | 43 (54.4) | 2 (100.0) | 45 (55.6) | 22 (53.7) | 25 (59.5) | 4 (36.4) | 43 (59.7) | 15 (50.0) | 31 (59.6) | 11 (47.8) | 36 (60.0) |
| Missing | 9 (10.8) | 0 (0.0) | 9 (11.4) | 0 (0.0) | 9 (11.1) | 7 (17.1) | 2 (4.8) | 4 (36.4) | 5 (6.9) | 4 (13.3) | 5 (9.6) | 6 (26.1) | 3 (5.0) |
| Sleep medication use |  |  |  |  |  |  |  |  |  |  |  |  |  |
| Yes | 16 (19.3) | 1 (25.0) | 15 (19.0) | 0 (0.0) | 16 (19.8) | 8 (19.5) | 8 (19.0) | 4 (36.4) | 12 (16.7) | 9 (30.0) | 7 (13.5) | 7 (30.4) | 9 (15.0) |
| No | 67 (80.7) | 3 (75.0) | 64 (81.0) | 2 (100.0) | 65 (80.2) | 33 (80.5) | 34 (81.0) | 7 (63.6) | 60 (83.3) | 21 (70.0) | 45 (86.5) | 16 (69.6) | 51 (85.0) |
| Missing | 0 (0.0) | 0 (0.0) | 0 (0.0) | 0 (0.0) | 0 (0.0) | 0 (0.0) | 0 (0.0) | 0 (0.0) | 0 (0.0) | 0 (0.0) | 0 (0.0) | 0 (0.0) | 0 (0.0) |
| Physical activity<sup>9</sup> |  |  |  |  |  |  |  |  |  |  |  |  |  |
| Met physical activity guidelines | 9 (10.8) | 0 (0.0) | 9 (11.4) | 0 (0.0) | 9 (11.1) | 4 (9.8) | 5 (11.9) | 2 (18.2) | 7 (9.7) | 4 (13.3) | 5 (9.6) | 2 (8.7) | 7 (11.7) |
| Some physical activity | 64 (77.1) | 3 (75.0) | 61 (77.2) | 1 (50.0) | 63 (77.8) | 31 (75.6) | 33 (78.6) | 8 (72.7) | 56 (77.8) | 24 (80.0) | 40 (76.9) | 19 (82.6) | 45 (75.0) |
| No physical activity | 10 (12.0) | 1 (25.0) | 9 (11.4) | 1 (50.0) | 9 (11.1) | 6 (14.6) | 4 (9.5) | 1 (9.1) | 9 (12.5) | 2 (6.7) | 7 (13.5) | 2 (8.7) | 8 (13.3) |
| Missing | 0 (0.0) | 0 (0.0) | 0 (0.0) | 0 (0.0) | 0 (0.0) | 0 (0.0) | 0 (0.0) | 0 (0.0) | 0 (0.0) | 0 (0.0) | 0 (0.0) | 0 (0.0) | 0 (0.0) |
| ***Sleep health dimensions*** |  |  |  |  |  |  |  |  |  |  |  |  |  |
| Sleep duration |  |  |  |  |  |  |  |  |  |  |  |  |  |
| Short (< 7 hrs) | 42 (50.6) | 3 (75.0) | 39 (49.4) | 1 (50.0) | 41 (50.6) | 23 (56.1) | 19 (45.2) | 7 (63.6) | 35 (48.6) | 10 (33.3) | 32 (61.5) | 13 (56.5) | 29 (48.3) |
| Recommended (≥7 hrs) | 41 (49.4) | 1 (25.0) | 40 (50.6) | 1 (50.0) | 40 (49.4) | 18 (43.9) | 23 (54.8) | 4 (36.4) | 37 (51.4) | 20 (66.7) | 20 (38.5) | 10 (43.5) | 31 (51.7) |
| Missing | 0 (0.0) | 0 (0.0) | 0 (0.0) | 0 (0.0) | 0 (0.0) | 0 (0.0) | 0 (0.0) | 0 (0.0) | 0 (0.0) | 0 (0.0) | 0 (0.0) | 0 (0.0) | 0 (0.0) |
| Long sleep onset latency |  |  |  |  |  |  |  |  |  |  |  |  |  |
| Yes | 35 (42.2) | 4 (100.0) | 31 (39.2) | 1 (50.0) | 34 (42.0) | 18 (43.9) | 17 (40.5) | 6 (54.5) | 29 (40.3) | 13 (43.3) | 21 (40.4) | 14 (60.9) | 21 (35.0) |
| No | 48 (57.8) | 0 (0.0) | 48 (60.8) | 1 (50.0) | 47 (58.0) | 23 (56.1) | 25 (59.5) | 5 (45.5) | 43 (59.7) | 17 (56.7) | 31 (59.6) | 9 (39.1) | 39 (65.0) |
| Missing | 0 (0.0) | 0 (0.0) | 0 (0.0) | 0 (0.0) | 0 (0.0) | 0 (0.0) | 0 (0.0) | 0 (0.0) | 0 (0.0) | 0 (0.0) | 0 (0.0) | 0 (0.0) | 0 (0.0) |
| Sleep maintenance difficulty |  |  |  |  |  |  |  |  |  |  |  |  |  |
| Yes | 32 (38.6) | 3 (75.0) | 29 (36.7) | 0 (0.0) | 32 (39.5) | 18 (43.9) | 14 (33.3) | 5 (45.5) | 27 (37.5) | 9 (30.0) | 23 (44.2) | 11 (47.8) | 21 (35.0) |
| No | 50 (60.2) | 1 (25.0) | 49 (62.0) | 1 (50.0) | 49 (60.5) | 23 (56.1) | 27 (64.3) | 6 (54.5) | 44 (61.1) | 21 (70.0) | 28 (53.8) | 12 (52.2) | 38 (63.3) |
| Missing | 1 (1.2) | 0 (0.0) | 1 (1.3) | 1 (50.0) | 0 (0.0) | 0 (0.0) | 1 (2.4) | 0 (0.0) | 1 (1.4) | 0 (0.0) | 1 (1.9) | 0 (0.0) | 1 (1.7) |
| Daytime dysfunction |  |  |  |  |  |  |  |  |  |  |  |  |  |
| Yes | 5 (6.0) | 0 (0.0) | 5 (6.3) | 0 (0.0) | 5 (6.2) | 5 (12.2) | 0 (0.0) | 1 (9.1) | 4 (5.6) | 2 (6.7) | 3 (5.8) | 2 (8.7) | 3 (5.0) |
| No | 77 (92.8) | 4 (100.0) | 73 (92.4) | 2 (100.0) | 75 (92.6) | 36 (87.8) | 41 (97.6) | 10 (90.9) | 67 (93.1) | 28 (93.3) | 48 (92.3) | 21 (91.3) | 56 (93.3) |
| Missing | 1 (1.2) | 0 (0.0) | 1 (1.3) | 0 (0.0) | 1 (1.2) | 0 (0.0) | 1 (2.4) | 0 (0.0) | 1 (1.4) | 0 (0.0) | 1 (1.9) | 0 (0.0) | 1 (1.7) |
| Diagnosed insomnia |  |  |  |  |  |  |  |  |  |  |  |  |  |
| Yes | 7 (8.4) | 1 (25.0) | 6 (7.6) | 0 (0.0) | 7 (8.6) | 6 (14.6) | 1 (2.4) | 2 (18.2) | 5 (6.9) | 3 (10.0) | 4 (7.7) | 4 (17.4) | 3 (5.0) |
| No | 76 (91.6) | 3 (75.0) | 73 (92.4) | 2 (100.0) | 74 (91.4) | 35 (85.4) | 41 (97.6) | 9 (81.8) | 67 (93.1) | 27 (90.0) | 48 (92.3) | 19 (82.6) | 57 (95.0) |
| Missing | 0 (0.0) | 0 (0.0) | 0 (0.0) | 0 (0.0) | 0 (0.0) | 0 (0.0) | 0 (0.0) | 0 (0.0) | 0 (0.0) | 0 (0.0) | 0 (0.0) | 0 (0.0) | 0 (0.0) |
| Diagnosed sleep apnea |  |  |  |  |  |  |  |  |  |  |  |  |  |
| Yes | 17 (20.5) | 1 (25.0) | 16 (20.3) | 1 (50.0) | 16 (19.8) | 9 (22.0) | 8 (19.0) | 3 (27.3) | 14 (19.4) | 8 (26.7) | 9 (17.3) | 6 (26.1) | 11 (18.3) |
| No | 66 (79.5) | 3 (75.0) | 63 (79.7) | 1 (50.0) | 65 (80.2) | 32 (78.0) | 34 (81.0) | 8 (72.7) | 58 (80.6) | 22 (73.3) | 43 (82.7) | 17 (73.9) | 49 (81.7) |
| Missing | 0 (0.0) | 0 (0.0) | 0 (0.0) | 0 (0.0) | 0 (0.0) | 0 (0.0) | 0 (0.0) | 0 (0.0) | 0 (0.0) | 0 (0.0) | 0 (0.0) | 0 (0.0) | 0 (0.0) |
| Cumulative poor sleep score<sup>10</sup> |  |  |  |  |  |  |  |  |  |  |  |  |  |
| High | 22 (26.5) | 3 (75.0) | 19 (24.1) | 0 (0.0) | 22 (27.2) | 14 (34.1) | 8 (19.0) | 5 (45.5) | 17 (23.6) | 8 (26.7) | 14 (26.9) | 10 (43.5) | 12 (20.0) |
| Low | 61 (73.5) | 1 (25.0) | 60 (75.9) | 2 (100.0) | 59 (72.8) | 27 (65.9) | 34 (81.0) | 6 (54.5) | 55 (76.4) | 22 (73.3) | 38 (73.1) | 13 (56.5) | 48 (80.0) |
| Missing | 0 (0.0) | 0 (0.0) | 0 (0.0) | 0 (0.0) | 0 (0.0) | 0 (0.0) | 0 (0.0) | 0 (0.0) | 0 (0.0) | 0 (0.0) | 0 (0.0) | 0 (0.0) | 0 (0.0) |
| Latent class of multidimensional sleep<sup>11,12</sup> |  |  |  |  |  |  |  |  |  |  |  |  |  |
| Favorable sleep | 45 (54.18) | 1 (25.8) | 44 (55.6) | 1 (50.8) | 44 (54.3) | 20 (48.8) | 25 (59.4) | 4 (36.1) | 41 (57.0) | 17 (56.5) | 27 (52.0) | 9 (39.1) | 36 (60.0) |
| Poor sleep | 38 (45.82) | 3 (74.3) | 35 (44.4) | 1 (49.2) | 37 (45.7) | 21 (51.2) | 17 (40.6) | 7 (63.9) | 31 (43.0) | 13 (43.5) | 25 (48.0) | 14 (60.9) | 24 (40.0) |
| **Other<sup>16</sup>** |  |  |  |  |  |  |  |  |  |  |  |  |  |
| **Characteristic** | **Total** | **Heating<sup>2</sup>** |  | **Cooling<sup>3</sup>** |  | **Moisture, mildew, or mold<sup>4</sup>** |  | **Renovations/<br>repairs for anything other than moisture<sup>5</sup>** |  | **Pests<sup>6</sup>** |  | **Adverse housing conditions<sup>7</sup>** |  |
|  |  | **No** | **Yes** | **No** | **Yes** | **Yes** | **No** | **Yes** | **No** | **Yes** | **No** | **High** | **Low** |
| Total | 80 (2.6) | 8 (10.0) | 72 (90.0) | 7 (8.8) | 73 (91.3) | 34 (42.5) | 46 (57.5) | 24 (30.0) | 56 (70.0) | 30 (41.7) | 42 (58.3) | 33 (41.3) | 47 (58.8) |
| ***Sociodemographic characteristics*** |  |  |  |  |  |  |  |  |  |  |  |  |  |
| Age (years) | 58.8 ± 14.7 | 62.8 ± 7.9 | 58.4 ± 15.2 | 59.5 ± 18.9 | 58.8 ± 14.4 | 56.6 ± 16.2 | 60.5 ± 13.4 | 58.4 ± 17.8 | 59.0 ± 13.3 | 55.7 ± 14.1 | 62.1 ± 4.1 | 57.0 ± 17.0 | 60.1 ± 12.9 |
| Sex |  |  |  |  |  |  |  |  |  |  |  |  |  |
| Men | 19 (23.8) | 1 (12.5) | 18 (25.0) | 2 (28.6) | 17 (23.3) | 8 (23.5) | 11 (23.9) | 7 (29.2) | 12 (21.4) | 8 (26.7) | 11 (26.2) | 8 (24.2) | 11 (23.4) |
| Women | 60 (75.0) | 7 (87.5) | 53 (73.6) | 5 (71.4) | 55 (75.3) | 25 (73.5) | 35 (76.1) | 17 (70.8) | 43 (76.8) | 22 (73.3) | 30 (71.4) | 25 (75.8) | 35 (74.5) |
| Missing | 1 (1.3) | 0 (0.0) | 1 (1.4) | 0 (0.0) | 1 (1.4) | 1 (2.9) | 0 (0.0) | 0 (0.0) | 1 (1.8) | 0 (0.0) | 1 (2.4) | 0 (0.0) | 1 (2.1) |
| Race and ethnicity |  |  |  |  |  |  |  |  |  |  |  |  |  |
| Hispanic or Latino | 0 (0.0) | 0 (0.0) | 0 (0.0) | 0 (0.0) | 0 (0.0) | 0 (0.0) | 0 (0.0) | 0 (0.0) | 0 (0.0) | 0 (0.0) | 0 (0.0) | 0 (0.0) | 0 (0.0) |
| Non-Hispanic Black | 20 (25.0) | 2 (25.0) | 18 (25.0) | 1 (14.3) | 19 (26.0) | 9 (26.5) | 11 (23.9) | 5 (20.8) | 15 (26.8) | 10 (33.3) | 7 (16.7) | 10 (30.3) | 10 (21.3) |
| Non-Hispanic White | 56 (70.0) | 5 (62.5) | 51 (70.8) | 5 (71.4) | 51 (69.9) | 24 (70.6) | 32 (69.6) | 17 (70.8) | 39 (69.6) | 19 (63.3) | 33 (78.6) | 21 (63.6) | 35 (74.5) |
| Another race and ethnicity | 4 (5.0) | 1 (12.5) | 3 (4.2) | 1 (14.3) | 3 (4.1) | 1 (2.9) | 3 (6.5) | 2 (8.3) | 2 (3.6) | 1 (3.3) | 2 (4.8) | 2 (6.1) | 2 (4.3) |
| Missing | 0 (0.0) | 0 (0.0) | 0 (0.0) | 0 (0.0) | 0 (0.0) | 0 (0.0) | 0 (0.0) | 0 (0.0) | 0 (0.0) | 0 (0.0) | 0 (0.0) | 0 (0.0) | 0 (0.0) |
| Educational attainment |  |  |  |  |  |  |  |  |  |  |  |  |  |
| ≤ High School/GED | 13 (16.3) | 2 (25.0) | 11 (15.3) | 1 (14.3) | 12 (16.4) | 4 (11.8) | 9 (19.6) | 3 (12.5) | 10 (17.9) | 5 (16.7) | 8 (19.0) | 5 (15.2) | 8 (17.0) |
| Some college/technical or vocational degree | 25 (31.3) | 2 (25.0) | 23 (31.9) | 0 (0.0) | 25 (34.2) | 12 (35.3) | 13 (28.3) | 9 (37.5) | 16 (28.6) | 9 (30.0) | 12 (28.6) | 10 (30.3) | 15 (31.9) |
| ≥ Bachelor’s degree | 37 (46.3) | 3 (37.5) | 34 (47.2) | 6 (85.7) | 31 (42.5) | 16 (47.1) | 21 (45.7) | 12 (50.0) | 25 (44.6) | 14 (46.7) | 19 (45.2) | 16 (48.5) | 21 (44.7) |
| Missing | 5 (6.3) | 1 (12.5) | 4 (5.6) | 0 (0.0) | 5 (6.8) | 2 (5.9) | 3 (6.5) | 0 (0.0) | 5 (8.9) | 2 (6.7) | 3 (7.1) | 2 (6.1) | 3 (6.4) |
| Annual household income |  |  |  |  |  |  |  |  |  |  |  |  |  |
| <\$20,000 - \$49,999 | 40 (50.0) | 6 (75.0) | 34 (47.2) | 5 (71.4) | 35 (47.9) | 20 (58.8) | 20 (43.5) | 14 (58.3) | 26 (46.4) | 17 (56.7) | 16 (38.1) | 22 (66.7) | 18 (38.3) |
| \$50,0000 - \$79,999 | 15 (18.8) | 0 (0.0) | 15 (20.8) | 0 (0.0) | 15 (20.5) | 5 (14.7) | 10 (21.7) | 3 (12.5) | 12 (21.4) | 6 (20.0) | 9 (21.4) | 4 (12.1) | 11 (23.4) |
| ≥ \$80,000 | 19 (23.8) | 1 (12.5) | 18 (25.0) | 2 (28.6) | 17 (23.3) | 7 (20.6) | 12 (26.1) | 7 (29.2) | 12 (21.4) | 5 (16.7) | 13 (31.0) | 5 (15.2) | 14 (29.8) |
| Missing | 6 (7.5) | 1 (12.5) | 5 (6.9) | 0 (0.0) | 6 (8.2) | 2 (5.9) | 4 (8.7) | 0 (0.0) | 6 (10.7) | 2 (6.7) | 4 (9.5) | 2 (6.1) | 4 (8.5) |
| ***Residential characteristics*** |  |  |  |  |  |  |  |  |  |  |  |  |  |
| Urbanicity/Rurality of current residence |  |  |  |  |  |  |  |  |  |  |  |  |  |
| Urban | 16 (20.0) | 2 (25.0) | 14 (19.4) | 1 (14.3) | 15 (20.5) | 7 (20.6) | 9 (19.6) | 8 (33.3) | 8 (14.3) | 8 (26.7) | 5 (11.9) | 9 (27.3) | 7 (14.9) |
| Suburban | 10 (12.5) | 1 (12.5) | 9 (12.5) | 2 (28.6) | 8 (11.0) | 4 (11.8) | 6 (13.0) | 3 (12.5) | 7 (12.5) | 4 (13.3) | 6 (14.3) | 4 (12.1) | 6 (12.8) |
| Small town | 17 (21.3) | 1 (12.5) | 16 (22.2) | 2 (28.6) | 15 (20.5) | 6 (17.6) | 11 (23.9) | 4 (16.7) | 13 (23.2) | 8 (26.7) | 9 (21.4) | 8 (24.2) | 9 (19.1) |
| Rural | 25 (31.3) | 2 (25.0) | 23 (31.9) | 2 (28.6) | 23 (31.5) | 10 (29.4) | 15 (32.6) | 6 (25.0) | 19 (33.9) | 7 (23.3) | 17 (40.5) | 7 (21.2) | 18 (38.3) |
| Other residence location | 6 (7.5) | 0 (0.0) | 6 (8.3) | 0 (0.0) | 6 (8.2) | 2 (5.9) | 4 (8.7) | 2 (8.3) | 4 (7.1) | 1 (3.3) | 4 (9.5) | 1 (3.0) | 5 (10.6) |
| Missing | 6 (7.5) | 2 (25.0) | 4 (5.6) | 0 (0.0) | 6 (8.2) | 5 (14.7) | 1 (2.2) | 1 (4.2) | 5 (8.9) | 2 (6.7) | 1 (2.4) | 4 (12.1) | 2 (4.3) |
| Duration of residency (months) | 166.4 ± 145.8 | 133.3 ± 182.3 | 169.8 ± 142.7 | 110.1 ± 162.4 | 172.2 ± 144.0 | 155.5 ± 137.7 | 174.2 ± 152.5 | 110.5 ± 123.2 | 190.0 ± 149.2 | 173.6 ± 145.9 | 173.7 ± 148.7 | 136.3 ± 128.9 | 188.1 ± 154.7 |
| ***Health behaviors and clinical characteristics*** |  |  |  |  |  |  |  |  |  |  |  |  |  |
| Current smoking |  |  |  |  |  |  |  |  |  |  |  |  |  |
| Yes | 9 (11.3) | 0 (0.0) | 9 (12.5) | 0 (0.0) | 9 (12.3) | 2 (5.9) | 7 (15.2) | 3 (12.5) | 6 (10.7) | 4 (13.3) | 4 (9.5) | 2 (6.1) | 7 (14.9) |
| No | 66 (82.5) | 7 (87.5) | 59 (81.9) | 7 (100.0) | 59 (80.8) | 30 (88.2) | 36 (78.3) | 21 (87.5) | 45 (80.4) | 24 (80.0) | 35 (83.3) | 29 (87.9) | 37 (78.7) |
| Missing | 5 (6.3) | 1 (12.5) | 4 (5.6) | 0 (0.0) | 5 (6.8) | 2 (5.9) | 3 (6.5) | 0 (0.0) | 5 (8.9) | 2 (6.7) | 3 (7.1) | 2 (6.1) | 3 (6.4) |
| Current alcohol use |  |  |  |  |  |  |  |  |  |  |  |  |  |
| Yes | 33 (41.3) | 4 (50.0) | 29 (40.3) | 4 (57.1) | 29 (39.7) | 13 (38.2) | 20 (43.5) | 12 (50.0) | 21 (37.5) | 9 (30.0) | 21 (50.0) | 13 (39.4) | 20 (42.6) |
| No | 34 (42.5) | 3 (37.5) | 31 (43.1) | 2 (28.6) | 32 (43.8) | 15 (44.1) | 19 (41.3) | 8 (33.3) | 26 (46.4) | 17 (56.7) | 14 (33.3) | 15 (45.5) | 19 (40.4) |
| Missing | 13 (16.3) | 1 (12.5) | 12 (16.7) | 1 (14.3) | 12 (16.4) | 6 (17.6) | 7 (15.2) | 4 (16.7) | 9 (16.1) | 4 (13.3) | 7 (16.7) | 5 (15.2) | 8 (17.0) |
| Body Mass Index (BMI, kg/m<sup>2</sup>) |  |  |  |  |  |  |  |  |  |  |  |  |  |
| Underweight (<18.5 kg/m<sup>2</sup>) | 2 (2.5) | 1 (12.5) | 1 (1.4) | 0 (0.0) | 2 (2.7) | 0 (0.0) | 2 (4.3) | 1 (4.2) | 1 (1.8) | 1 (3.3) | 1 (2.4) | 1 (3.0) | 1 (2.1) |
| Recommended weight (18.5 - < 25 kg/m<sup>2</sup>) | 24 (30.0) | 1 (12.5) | 23 (31.9) | 4 (57.1) | 20 (27.4) | 12 (35.3) | 12 (26.1) | 6 (25.0) | 18 (32.1) | 7 (23.3) | 16 (38.1) | 8 (24.2) | 16 (34.0) |
| Overweight (25 - < 30 kg/m<sup>2</sup>) | 24 (30.0) | 1 (12.5) | 23 (31.9) | 1 (14.3) | 23 (31.5) | 11 (32.4) | 13 (28.3) | 11 (45.8) | 13 (23.2) | 11 (36.7) | 11 (26.2) | 11 (33.3) | 13 (27.7) |
| Obesity (≥ 30 kg/m<sup>2</sup>) | 24 (30.0) | 4 (50.0) | 20 (27.8) | 2 (28.6) | 22 (30.1) | 8 (23.5) | 16 (34.8) | 5 (20.8) | 19 (33.9) | 8 (26.7) | 11 (26.2) | 10 (30.3) | 14 (29.8) |
| Missing | 6 (7.5) | 1 (12.5) | 5 (6.9) | 0 (0.0) | 6 (8.2) | 3 (8.8) | 3 (6.5) | 1 (4.2) | 5 (8.9) | 3 (10.0) | 3 (7.1) | 3 (9.1) | 3 (6.4) |
| Sleep medication use |  |  |  |  |  |  |  |  |  |  |  |  |  |
| Yes | 13 (16.3) | 1 (12.5) | 12 (16.7) | 0 (0.0) | 13 (17.8) | 4 (11.8) | 9 (19.6) | 2 (8.3) | 11 (19.6) | 6 (20.0) | 7 (16.7) | 3 (9.1) | 10 (21.3) |
| No | 62 (77.5) | 5 (62.5) | 57 (79.2) | 6 (85.7) | 56 (76.7) | 29 (85.3) | 33 (71.7) | 22 (91.7) | 40 (71.4) | 24 (80.0) | 31 (73.8) | 28 (84.8) | 34 (72.3) |
| Missing | 5 (6.3) | 2 (25.0) | 3 (4.2) | 1 (14.3) | 4 (5.5) | 1 (2.9) | 4 (8.7) | 0 (0.0) | 5 (8.9) | 0 (0.0) | 4 (9.5) | 2 (6.1) | 3 (6.4) |
| Physical activity<sup>9</sup> |  |  |  |  |  |  |  |  |  |  |  |  |  |
| Met physical activity guidelines | 13 (16.3) | 1 (12.5) | 12 (16.7) | 3 (42.9) | 10 (13.7) | 5 (14.7) | 8 (17.4) | 3 (12.5) | 10 (17.9) | 5 (16.7) | 5 (11.9) | 6 (18.2) | 7 (14.9) |
| Some physical activity | 53 (66.3) | 5 (62.5) | 48 (66.7) | 4 (57.1) | 49 (67.1) | 23 (67.6) | 30 (65.2) | 17 (70.8) | 36 (64.3) | 21 (70.0) | 28 (66.7) | 23 (69.7) | 30 (63.8) |
| No physical activity | 14 (17.5) | 2 (25.0) | 12 (16.7) | 0 (0.0) | 14 (19.2) | 6 (17.6) | 8 (17.4) | 4 (16.7) | 10 (17.9) | 4 (13.3) | 9 (21.4) | 4 (12.1) | 10 (21.3) |
| Missing | 0 (0.0) | 0 (0.0) | 0 (0.0) | 0 (0.0) | 0 (0.0) | 0 (0.0) | 0 (0.0) | 0 (0.0) | 0 (0.0) | 0 (0.0) | 0 (0.0) | 0 (0.0) | 0 (0.0) |
| ***Sleep health dimensions*** |  |  |  |  |  |  |  |  |  |  |  |  |  |
| Sleep duration |  |  |  |  |  |  |  |  |  |  |  |  |  |
| Short (< 7 hrs) | 34 (42.5) | 2 (25.0) | 32 (44.4) | 1 (14.3) | 33 (45.2) | 17 (50.0) | 17 (37.0) | 11 (45.8) | 23 (41.1) | 17 (56.7) | 12 (28.6) | 15 (45.5) | 19 (40.4) |
| Recommended (≥7 hrs) | 46 (57.5) | 6 (75.0) | 40 (55.6) | 6 (85.7) | 40 (54.8) | 17 (50.0) | 29 (63.0) | 13 (54.2) | 33 (58.9) | 13 (43.3) | 30 (71.4) | 18 (54.5) | 28 (59.6) |
| Missing | 0 (0.0) | 0 (0.0) | 0 (0.0) | 0 (0.0) | 0 (0.0) | 0 (0.0) | 0 (0.0) | 0 (0.0) | 0 (0.0) | 0 (0.0) | 0 (0.0) | 0 (0.0) | 0 (0.0) |
| Long sleep onset latency |  |  |  |  |  |  |  |  |  |  |  |  |  |
| Yes | 23 (28.8) | 3 (37.5) | 20 (27.8) | 3 (42.9) | 20 (27.4) | 11 (32.4) | 12 (26.1) | 6 (25.0) | 17 (30.4) | 13 (43.3) | 8 (19.0) | 10 (30.3) | 13 (27.7) |
| No | 57 (71.3) | 5 (62.5) | 52 (72.2) | 4 (57.1) | 53 (72.6) | 23 (67.6) | 34 (73.9) | 18 (75.0) | 39 (69.6) | 17 (56.7) | 34 (81.0) | 23 (69.7) | 34 (72.3) |
| Missing | 0 (0.0) | 0 (0.0) | 0 (0.0) | 0 (0.0) | 0 (0.0) | 0 (0.0) | 0 (0.0) | 0 (0.0) | 0 (0.0) | 0 (0.0) | 0 (0.0) | 0 (0.0) | 0 (0.0) |
| Sleep maintenance difficulty |  |  |  |  |  |  |  |  |  |  |  |  |  |
| Yes | 22 (27.5) | 1 (12.5) | 21 (29.2) | 0 (0.0) | 22 (30.1) | 9 (26.5) | 13 (28.3) | 3 (12.5) | 19 (33.9) | 7 (23.3) | 13 (31.0) | 5 (15.2) | 17 (36.2) |
| No | 56 (70.0) | 7 (87.5) | 49 (68.1) | 7 (100.0) | 49 (67.1) | 24 (70.6) | 32 (69.6) | 21 (87.5) | 35 (62.5) | 23 (76.7) | 28 (66.7) | 28 (84.8) | 28 (59.6) |
| Missing | 2 (2.5) | 0 (0.0) | 2 (2.8) | 0 (0.0) | 2 (2.7) | 1 (2.9) | 1 (2.2) | 0 (0.0) | 2 (3.6) | 0 (0.0) | 1 (2.4) | 0 (0.0) | 2 (4.3) |
| Daytime dysfunction |  |  |  |  |  |  |  |  |  |  |  |  |  |
| Yes | 3 (3.8) | 0 (0.0) | 3 (4.2) | 0 (0.0) | 3 (4.1) | 3 (8.8) | 0 (0.0) | 1 (4.2) | 2 (3.6) | 2 (6.7) | 0 (0.0) | 2 (6.1) | 1 (2.1) |
| No | 73 (91.3) | 7 (87.5) | 66 (91.7) | 7 (100.0) | 66 (90.4) | 28 (82.4) | 45 (97.8) | 23 (95.8) | 50 (89.3) | 28 (93.3) | 39 (92.9) | 30 (90.9) | 43 (91.5) |
| Missing | 4 (5.0) | 1 (12.5) | 3 (4.2) | 0 (0.0) | 4 (5.5) | 3 (8.8) | 1 (2.2) | 0 (0.0) | 4 (7.1) | 0 (0.0) | 3 (7.1) | 1 (3.0) | 3 (6.4) |
| Diagnosed insomnia |  |  |  |  |  |  |  |  |  |  |  |  |  |
| Yes | 3 (3.8) | 0 (0.0) | 3 (4.2) | 0 (0.0) | 3 (4.1) | 0 (0.0) | 3 (6.5) | 0 (0.0) | 3 (5.4) | 1 (3.3) | 2 (4.8) | 0 (0.0) | 3 (6.4) |
| No | 77 (96.3) | 8 (100.0) | 69 (95.8) | 7 (100.0) | 70 (95.9) | 34 (100.0) | 43 (93.5) | 24 (100.0) | 53 (94.6) | 29 (96.7) | 40 (95.2) | 33 (100.0) | 44 (93.6) |
| Missing | 0 (0.0) | 0 (0.0) | 0 (0.0) | 0 (0.0) | 0 (0.0) | 0 (0.0) | 0 (0.0) | 0 (0.0) | 0 (0.0) | 0 (0.0) | 0 (0.0) | 0 (0.0) | 0 (0.0) |
| Diagnosed sleep apnea |  |  |  |  |  |  |  |  |  |  |  |  |  |
| Yes | 16 (20.0) | 1 (12.5) | 15 (20.8) | 0 (0.0) | 16 (21.9) | 7 (20.6) | 9 (19.6) | 3 (12.5) | 13 (23.2) | 6 (20.0) | 9 (21.4) | 5 (15.2) | 11 (23.4) |
| No | 64 (80.0) | 7 (87.5) | 57 (79.2) | 7 (100.0) | 57 (78.1) | 27 (79.4) | 37 (80.4) | 21 (87.5) | 43 (76.8) | 24 (80.0) | 33 (78.6) | 28 (84.8) | 36 (76.6) |
| Missing | 0 (0.0) | 0 (0.0) | 0 (0.0) | 0 (0.0) | 0 (0.0) | 0 (0.0) | 0 (0.0) | 0 (0.0) | 0 (0.0) | 0 (0.0) | 0 (0.0) | 0 (0.0) | 0 (0.0) |
| Cumulative poor sleep score<sup>10</sup> |  |  |  |  |  |  |  |  |  |  |  |  |  |
| High | 11 (13.8) | 1 (12.5) | 10 (13.9) | 0 (0.0) | 11 (15.1) | 3 (8.8) | 8 (17.4) | 0 (0.0) | 11 (19.6) | 5 (16.7) | 5 (11.9) | 1 (3.0) | 10 (21.3) |
| Low | 69 (86.3) | 7 (87.5) | 62 (86.1) | 7 (100.0) | 62 (84.9) | 31 (91.2) | 38 (82.6) | 24 (100.0) | 45 (80.4) | 25 (83.3) | 37 (88.1) | 32 (97.0) | 37 (78.7) |
| Missing | 0 (0.0) | 0 (0.0) | 0 (0.0) | 0 (0.0) | 0 (0.0) | 0 (0.0) | 0 (0.0) | 0 (0.0) | 0 (0.0) | 0 (0.0) | 0 (0.0) | 0 (0.0) | 0 (0.0) |
| Latent class of multidimensional sleep<sup>11,12</sup> |  |  |  |  |  |  |  |  |  |  |  |  |  |
| Favorable sleep | 56 (69.87) | 6 (75.1) | 50 (69.3) | 7 (100.0) | 49 (67.0) | 23 (67.6) | 33 (71.5) | 19 (78.9) | 37 (66.0) | 19 (63.1) | 33 (78.5) | 26 (78.6) | 30 (63.7) |
| Poor sleep | 24 (30.13) | 2 (24.9) | 22 (30.7) | 0 (0.0) | 24 (33.0) | 11 (32.4) | 13 (28.5) | 5 (21.2) | 19 (34.0) | 11 (36.9) | 9 (21.5) | 7 (21.4) | 17 (36.3) |

Data are presented as mean ± standard deviation or n (%).
<sup>1</sup>Missing type of current residence: n = 8
<sup>2</sup>Absence of a central heating system was assessed by asking participants, 'Does your current residence have a central heating system with ducts that blow air into most rooms?'. Participants responded 'yes' or 'no'.
<sup>3</sup>Absence of a cooling system was assessed by asking participants, 'Do you use air conditioning to cool your current residence?'. Participants responded 'yes' or 'no'.
<sup>4</sup>Moisture, mildew, or mold was assessed by asking participants four questions regarding dampness, mildew odor or musty smell, renovations/repairs due to moisture damage, and presence of mold: '(1) During the past 12 months, has there been water or dampness in your residence from broken pipes, leaks, heavy rain, or floods', dichotomized as 'yes' or 'no'; (2) 'How many weeks in the last 52 weeks (1 year) has your residence had a mildew odor or musty smell', dichotomized as 'yes' for  ≥1 week and 'no' for 0 weeks; (3) 'During the time you have lived there, have there been renovations or repairs (due to moisture damage) in your residence?', dichotomized as 'yes' or 'no'; and (4) 'How many weeks in the last 52 weeks (1 year) have you noticed mold in our residence dichotomized as 'yes' for ≥ 1 week and 'no' for 0 weeks. The responses to the prior four questions to capture moisture, mildew, or mold were combined and dichotomized as ‘yes’ if participants responded ‘yes’ or ‘1 or more weeks’ to any of the questions versus ‘no’ if participants responded ‘no’ or ‘0 weeks’ to all the questions. Further, if participants left ≤3 responses blank but reported ‘no’ to at least one question about moisture, mildew, or mold (~4% of observations), response was categorized as ‘no’. If participants did not respond to any of the four questions, moisture, mildew, or mold was coded as missing..
<sup>5</sup>Renovations/repairs for anything other than moisture was assessed by asking participants, 'Other than for moisture damage, has there been painting, wall-papering, or floor refinishing in your current residence during the past 12 months?'. Participants responded 'yes' or 'no'.
<sup>6</sup>Pests was assessed by asking participants, 'During the time you have been living in your current residence, has your residence ever been treated regularly with insecticides or pesticides, either by you or someone else?'. Participants responded 'yes' or 'no'.
<sup>7</sup>Adverse housing conditions is a cumulative measure of all adverse physical housing conditions. This was defined as 'High' if participants reported ≥ 2 housing exposures and 'Low' if participants reported < 2 housing exposures.
<sup>8</sup>Missing housing conditions among apartments: 'Heating' (n = 1); 'Moisture, mildew, or mold' (n = 1); 'Pests' (n =55)
<sup>9</sup>Individuals reported physical activity responding to three questions: (1) 'Times per week on average spent exercising more than 15 minutes - mild exercise', (2) 'Times per week on average spent exercising more than 15 minutes - moderate exercise', and (3) 'Times per week on average spent exercising more than 15 minutes - strenuous exercise'. Physical activity was defined as 'Met physical activity requirements' if participants reported any combination of having 75 minutes of strenuous exercise or 150 minutes of moderate exercise, 'Some physical activity' if participants reported any amount of exercise less than 75 minutes of strenuous exercise or 150 minutes of moderate exercise, and 'No physical activity if participants reported 0 times per week for mild, moderate, and strenuous exercise.
<sup>10</sup>Cumulative poor sleep score was derived by allotting one point per sleep dimension. High poor sleep score was defined as having a score of ≥ 3 sleep health dimensions. Low poor sleep score was defined as having a score of < 3 sleep health dimensions.
<sup>11</sup>The sum counts may not match the total N because pooled estimates are based on averaged class proportions across imputations. Pooled results reflect averaged proportions rather than raw counts.
<sup>12</sup>Multiple imputation was applied only to the covariates in the latent class model. Since latent class indicators were not imputed, individuals missing all latent class indicators could not be assigned a posterior class probability and as such, were excluded from the latent class frequency counts.
<sup>13</sup>Missing housing conditions among Detached houses: 'Heating' (n =4); 'Pests' (n = 31)
<sup>14</sup>Missing housing conditions among Duplex/Triplex or Row/Town houses: 'Heating' (n = 1); 'Pests' (n = 17)
<sup>15</sup>Missing housing conditions among Mobile homes/Trailers: 'Pests' (n = 1)
<sup>16</sup>Missing housing conditions among Other types of residences: 'Pests' (n = 1)

**Supplemental Table 9.** Sociodemographic characteristics, health behaviors, clinical characteristics, residential characteristics, and sleep health dimensions of PEGS participants (n = 3,070) by housing condition and urbanicity/rurality^1^.

| **Characteristic** | **Total** | **Heating<sup>2</sup>** |  | **Cooling<sup>3</sup>** |  | **Moisture, mildew, or mold<sup>4</sup>** |  | **Renovations/repairs for anything other than moisture<sup>5</sup>** |  | **Pests<sup>6</sup>** |  | **Adverse housing conditions<sup>7</sup>** |  |
|---|---|---|---|---|---|---|---|---|---|---|---|---|---|
| **Urban<sup>8</sup>** |  |  |  |  |  |  |  |  |  |  |  |  |  |
|  |  | **No** | **Yes** | **No** | **Yes** | **Yes** | **No** | **Yes** | **No** | **Yes** | **No** | **High** | **Low** |
| Total | 698 (23.0) | 82 (11.7) | 616 (88.3) | 40 (5.7) | 658 (94.3) | 315 (45.1) | 383 (54.9) | 200 (28.7) | 498 (71.3) | 307 (46.9) | 347 (53.1) | 289 (41.4) | 409 (58.6) |
| ***Sociodemographic characteristics*** |  |  |  |  |  |  |  |  |  |  |  |  |  |
| Age (years) | 50.2 ± 16 | 40.8 ± 13.8 | 51.4 ± 15.8 | 39.7 ± 12.9 | 50.8 ± 15.9 | 49.7 ± 15.9 | 50.6 ± 16.1 | 45.7 ± 14.5 | 52 ± 16.2 | 52.4 ± 15.4 | 49.4 ± 16.2 | 47.8 ± 15.5 | 51.9 ± 16.1 |
| Sex |  |  |  |  |  |  |  |  |  |  |  |  |  |
| Men | 229 (32.8) | 34 (41.5) | 195 (31.7) | 20 (50.0) | 209 (31.8) | 95 (30.2) | 134 (35.0) | 63 (31.5) | 166 (33.3) | 89 (29.0) | 129 (37.2) | 92 (31.8) | 137 (33.5) |
| Women | 466 (66.8) | 47 (57.3) | 419 (68.0) | 20 (50.0) | 446 (67.8) | 217 (68.9) | 249 (65.0) | 137 (68.5) | 329 (66.1) | 217 (70.7) | 216 (62.2) | 195 (67.5) | 271 (66.3) |
| Missing | 3 (0.4) | 1 (1.2) | 2 (0.3) | 0 (0.0) | 3 (0.5) | 3 (1.0) | 0 (0.0) | 0 (0.0) | 3 (0.6) | 1 (0.3) | 2 (0.6) | 2 (0.7) | 1 (0.2) |
| Race and ethnicity |  |  |  |  |  |  |  |  |  |  |  |  |  |
| Hispanic or Latino | 33 (4.7) | 6 (7.3) | 27 (4.4) | 2 (5.0) | 31 (4.7) | 7 (2.2) | 26 (6.8) | 9 (4.5) | 24 (4.8) | 15 (4.9) | 16 (4.6) | 8 (2.8) | 25 (6.1) |
| Non-Hispanic Black | 129 (18.5) | 9 (11.0) | 120 (19.5) | 6 (15.0) | 123 (18.7) | 59 (18.7) | 70 (18.3) | 29 (14.5) | 100 (20.1) | 62 (20.2) | 60 (17.3) | 52 (18.0) | 77 (18.8) |
| Non-Hispanic White | 501 (71.8) | 58 (70.7) | 443 (71.9) | 29 (72.5) | 472 (71.7) | 230 (73.0) | 271 (70.8) | 154 (77.0) | 347 (69.7) | 218 (71.0) | 254 (73.2) | 211 (73.0) | 290 (70.9) |
| Another race and ethnicity | 33 (4.7) | 9 (11.0) | 24 (3.9) | 3 (7.5) | 30 (4.6) | 17 (5.4) | 16 (4.2) | 8 (4.0) | 25 (5.0) | 11 (3.6) | 16 (4.6) | 17 (5.9) | 16 (3.9) |
| Missing | 2 (0.3) | 0 (0.0) | 2 (0.3) | 0 (0.0) | 2 (0.3) | 2 (0.6) | 0 (0.0) | 0 (0.0) | 2 (0.4) | 1 (0.3) | 1 (0.3) | 1 (0.3) | 1 (0.2) |
| Educational attainment |  |  |  |  |  |  |  |  |  |  |  |  |  |
| ≤ High School/GED | 32 (4.6) | 1 (1.2) | 31 (5.0) | 2 (5.0) | 30 (4.6) | 10 (3.2) | 22 (5.7) | 5 (2.5) | 27 (5.4) | 13 (4.2) | 15 (4.3) | 10 (3.5) | 22 (5.4) |
| Some college/technical or vocational degree | 114 (16.3) | 10 (12.2) | 104 (16.9) | 1 (2.5) | 113 (17.2) | 47 (14.9) | 67 (17.5) | 33 (16.5) | 81 (16.3) | 55 (17.9) | 54 (15.6) | 43 (14.9) | 71 (17.4) |
| ≥ Bachelor’s degree | 470 (67.3) | 59 (72.0) | 411 (66.7) | 33 (82.5) | 437 (66.4) | 210 (66.7) | 260 (67.9) | 149 (74.5) | 321 (64.5) | 205 (66.8) | 236 (68.0) | 199 (68.9) | 271 (66.3) |
| Missing | 82 (11.7) | 12 (14.6) | 70 (11.4) | 4 (10.0) | 78 (11.9) | 48 (15.2) | 34 (8.9) | 13 (6.5) | 69 (13.9) | 34 (11.1) | 42 (12.1) | 37 (12.8) | 45 (11.0) |
| Annual household income |  |  |  |  |  |  |  |  |  |  |  |  |  |
| <\$20,000 - \$49,999 | 210 (30.1) | 35 (42.7) | 175 (28.4) | 17 (42.5) | 193 (29.3) | 99 (31.4) | 111 (29.0) | 58 (29.0) | 152 (30.5) | 76 (24.8) | 112 (32.3) | 87 (30.1) | 123 (30.1) |
| \$50,0000 - \$79,999 | 178 (25.5) | 10 (12.2) | 168 (27.3) | 4 (10.0) | 174 (26.4) | 78 (24.8) | 100 (26.1) | 63 (31.5) | 115 (23.1) | 85 (27.7) | 84 (24.2) | 72 (24.9) | 106 (25.9) |
| ≥ \$80,000 | 218 (31.2) | 24 (29.3) | 194 (31.5) | 14 (35.0) | 204 (31.0) | 87 (27.6) | 131 (34.2) | 65 (32.5) | 153 (30.7) | 108 (35.2) | 104 (30.0) | 90 (31.1) | 128 (31.3) |
| Missing | 92 (13.2) | 13 (15.9) | 79 (12.8) | 5 (12.5) | 87 (13.2) | 51 (16.2) | 41 (10.7) | 14 (7.0) | 78 (15.7) | 38 (12.4) | 47 (13.5) | 40 (13.8) | 52 (12.7) |
| ***Residential characteristics*** |  |  |  |  |  |  |  |  |  |  |  |  |  |
| Type of current residence |  |  |  |  |  |  |  |  |  |  |  |  |  |
| Detached house | 397 (56.9) | 25 (30.5) | 372 (60.4) | 11 (27.5) | 386 (58.7) | 185 (58.7) | 212 (55.4) | 121 (60.5) | 276 (55.4) | 194 (63.2) | 194 (55.9) | 165 (57.1) | 232 (56.7) |
| Duplex/triplex or Row house/town house | 122 (17.5) | 15 (18.3) | 107 (17.4) | 9 (22.5) | 113 (17.2) | 54 (17.1) | 68 (17.8) | 28 (14.0) | 94 (18.9) | 44 (14.3) | 71 (20.5) | 40 (13.8) | 82 (20.0) |
| Apartment | 156 (22.3) | 40 (48.8) | 116 (18.8) | 18 (45.0) | 138 (21.0) | 68 (21.6) | 88 (23.0) | 43 (21.5) | 113 (22.7) | 57 (18.6) | 74 (21.3) | 75 (26.0) | 81 (19.8) |
| Mobile home / trailer | 6 (0.9) | 0 (0.0) | 6 (1.0) | 1 (2.5) | 5 (0.8) | 1 (0.3) | 5 (1.3) | 0 (0.0) | 6 (1.2) | 4 (1.3) | 2 (0.6) | 0 (0.0) | 6 (1.5) |
| Other type of residence | 16 (2.3) | 2 (2.4) | 14 (2.3) | 1 (2.5) | 15 (2.3) | 7 (2.2) | 9 (2.3) | 8 (4.0) | 8 (1.6) | 8 (2.6) | 5 (1.4) | 9 (3.1) | 7 (1.7) |
| Missing | 1 (0.1) | 0 (0.0) | 1 (0.2) | 0 (0.0) | 1 (0.2) | 0 (0.0) | 1 (0.3) | 0 (0.0) | 1 (0.2) | 0 (0.0) | 1 (0.3) | 0 (0.0) | 1 (0.2) |
| Duration of residency (months) | 122.9 ± 127.2 | 81.4 ± 121.9 | 128.5 ± 127 | 54.1 ± 87.5 | 127.2 ± 128.1 | 134.7 ± 128 | 113 ± 125.9 | 95.9 ± 111.6 | 134 ± 131.7 | 144.2 ± 125.7 | 116.4 ± 29.7 | 124.1 ± 126.5 | 122 ± 127.9 |
| ***Health behaviors and clinical characteristics*** |  |  |  |  |  |  |  |  |  |  |  |  |  |
| Current smoking |  |  |  |  |  |  |  |  |  |  |  |  |  |
| Yes | 49 (7.0) | 5 (6.1) | 44 (7.1) | 2 (5.0) | 47 (7.1) | 18 (5.7) | 31 (8.1) | 13 (6.5) | 36 (7.2) | 14 (4.6) | 28 (8.1) | 16 (5.5) | 33 (8.1) |
| No | 566 (81.1) | 65 (79.3) | 501 (81.3) | 34 (85.0) | 532 (80.9) | 250 (79.4) | 316 (82.5) | 174 (87.0) | 392 (78.7) | 258 (84.0) | 276 (79.5) | 236 (81.7) | 330 (80.7) |
| Missing | 83 (11.9) | 12 (14.6) | 71 (11.5) | 4 (10.0) | 79 (12.0) | 47 (14.9) | 36 (9.4) | 13 (6.5) | 70 (14.1) | 35 (11.4) | 43 (12.4) | 37 (12.8) | 46 (11.2) |
| Current alcohol use |  |  |  |  |  |  |  |  |  |  |  |  |  |
| Yes | 435 (62.3) | 59 (72.0) | 376 (61.0) | 32 (80.0) | 403 (61.2) | 181 (57.5) | 254 (66.3) | 136 (68.0) | 299 (60.0) | 182 (59.3) | 221 (63.7) | 181 (62.6) | 254 (62.1) |
| No | 144 (20.6) | 9 (11.0) | 135 (21.9) | 2 (5.0) | 142 (21.6) | 73 (23.2) | 71 (18.5) | 39 (19.5) | 105 (21.1) | 74 (24.1) | 66 (19.0) | 55 (19.0) | 89 (21.8) |
| Missing | 119 (17.0) | 14 (17.1) | 105 (17.0) | 6 (15.0) | 113 (17.2) | 61 (19.4) | 58 (15.1) | 25 (12.5) | 94 (18.9) | 51 (16.6) | 60 (17.3) | 53 (18.3) | 66 (16.1) |
| Body Mass Index (BMI, kg/m<sup>2</sup>) |  |  |  |  |  |  |  |  |  |  |  |  |  |
| Underweight (<18.5 kg/m<sup>2</sup>) | 6 (0.9) | 2 (2.4) | 4 (0.6) | 0 (0.0) | 6 (0.9) | 1 (0.3) | 5 (1.3) | 3 (1.5) | 3 (0.6) | 1 (0.3) | 5 (1.4) | 2 (0.7) | 4 (1.0) |
| Recommended weight (18.5 - < 25 kg/m<sup>2</sup>) | 247 (35.4) | 35 (42.7) | 212 (34.4) | 26 (65.0) | 221 (33.6) | 106 (33.7) | 141 (36.8) | 89 (44.5) | 158 (31.7) | 101 (32.9) | 127 (36.6) | 109 (37.7) | 138 (33.7) |
| Overweight (25 - < 30 kg/m<sup>2</sup>) | 179 (25.6) | 18 (22.0) | 161 (26.1) | 6 (15.0) | 173 (26.3) | 73 (23.2) | 106 (27.7) | 57 (28.5) | 122 (24.5) | 81 (26.4) | 88 (25.4) | 68 (23.5) | 111 (27.1) |
| Obesity (≥ 30 kg/m<sup>2</sup>) | 183 (26.2) | 14 (17.1) | 169 (27.4) | 3 (7.5) | 180 (27.4) | 86 (27.3) | 97 (25.3) | 38 (19.0) | 145 (29.1) | 89 (29.0) | 83 (23.9) | 71 (24.6) | 112 (27.4) |
| Missing | 83 (11.9) | 13 (15.9) | 70 (11.4) | 5 (12.5) | 78 (11.9) | 49 (15.6) | 34 (8.9) | 13 (6.5) | 70 (14.1) | 35 (11.4) | 44 (12.7) | 39 (13.5) | 44 (10.8) |
| Sleep medication use |  |  |  |  |  |  |  |  |  |  |  |  |  |
| Yes | 75 (10.7) | 4 (4.9) | 71 (11.5) | 2 (5.0) | 73 (11.1) | 36 (11.4) | 39 (10.2) | 21 (10.5) | 54 (10.8) | 45 (14.7) | 25 (7.2) | 35 (12.1) | 40 (9.8) |
| No | 611 (87.5) | 77 (93.9) | 534 (86.7) | 37 (92.5) | 574 (87.2) | 275 (87.3) | 336 (87.7) | 177 (88.5) | 434 (87.1) | 256 (83.4) | 316 (91.1) | 250 (86.5) | 361 (88.3) |
| Missing | 12 (1.7) | 1 (1.2) | 11 (1.8) | 1 (2.5) | 11 (1.7) | 4 (1.3) | 8 (2.1) | 2 (1.0) | 10 (2.0) | 6 (2.0) | 6 (1.7) | 4 (1.4) | 8 (2.0) |
| Physical activity<sup>9</sup> |  |  |  |  |  |  |  |  |  |  |  |  |  |
| Met physical activity guidelines | 111 (15.9) | 18 (22.0) | 93 (15.1) | 13 (32.5) | 98 (14.9) | 42 (13.3) | 69 (18.0) | 31 (15.5) | 80 (16.1) | 38 (12.4) | 66 (19.0) | 38 (13.1) | 73 (17.8) |
| Some physical activity | 532 (76.2) | 60 (73.2) | 472 (76.6) | 25 (62.5) | 507 (77.1) | 251 (79.7) | 281 (73.4) | 160 (80.0) | 372 (74.7) | 241 (78.5) | 261 (75.2) | 231 (79.9) | 301 (73.6) |
| No physical activity | 50 (7.2) | 3 (3.7) | 47 (7.6) | 2 (5.0) | 48 (7.3) | 20 (6.3) | 30 (7.8) | 9 (4.5) | 41 (8.2) | 26 (8.5) | 18 (5.2) | 18 (6.2) | 32 (7.8) |
| Missing | 5 (0.7) | 1 (1.2) | 4 (0.6) | 0 (0.0) | 5 (0.8) | 2 (0.6) | 3 (0.8) | 0 (0.0) | 5 (1.0) | 2 (0.7) | 2 (0.6) | 2 (0.7) | 3 (0.7) |
| ***Sleep health dimensions*** |  |  |  |  |  |  |  |  |  |  |  |  |  |
| Sleep duration |  |  |  |  |  |  |  |  |  |  |  |  |  |
| Short (< 7 hrs) | 270 (38.7) | 32 (39.0) | 238 (38.6) | 18 (45.0) | 252 (38.3) | 118 (37.5) | 152 (39.7) | 77 (38.5) | 193 (38.8) | 125 (40.7) | 128 (36.9) | 117 (40.5) | 153 (37.4) |
| Recommended (≥7 hrs) | 421 (60.3) | 50 (61.0) | 371 (60.2) | 21 (52.5) | 400 (60.8) | 196 (62.2) | 225 (58.7) | 123 (61.5) | 298 (59.8) | 180 (58.6) | 215 (62.0) | 171 (59.2) | 250 (61.1) |
| Missing | 7 (1.0) | 0 (0.0) | 7 (1.1) | 1 (2.5) | 6 (0.9) | 1 (0.3) | 6 (1.6) | 0 (0.0) | 7 (1.4) | 2 (0.7) | 4 (1.2) | 1 (0.3) | 6 (1.5) |
| Long sleep onset latency |  |  |  |  |  |  |  |  |  |  |  |  |  |
| Yes | 234 (33.5) | 25 (30.5) | 209 (33.9) | 11 (27.5) | 223 (33.9) | 115 (36.5) | 119 (31.1) | 70 (35.0) | 164 (32.9) | 99 (32.2) | 117 (33.7) | 100 (34.6) | 134 (32.8) |
| No | 458 (65.6) | 57 (69.5) | 401 (65.1) | 28 (70.0) | 430 (65.3) | 199 (63.2) | 259 (67.6) | 130 (65.0) | 328 (65.9) | 206 (67.1) | 226 (65.1) | 188 (65.1) | 270 (66.0) |
| Missing | 6 (0.9) | 0 (0.0) | 6 (1.0) | 1 (2.5) | 5 (0.8) | 1 (0.3) | 5 (1.3) | 0 (0.0) | 6 (1.2) | 2 (0.7) | 4 (1.2) | 1 (0.3) | 5 (1.2) |
| Sleep maintenance difficulty |  |  |  |  |  |  |  |  |  |  |  |  |  |
| Yes | 228 (32.7) | 19 (23.2) | 209 (33.9) | 10 (25.0) | 218 (33.1) | 110 (34.9) | 118 (30.8) | 74 (37.0) | 154 (30.9) | 95 (30.9) | 121 (34.9) | 94 (32.5) | 134 (32.8) |
| No | 458 (65.6) | 63 (76.8) | 395 (64.1) | 28 (70.0) | 430 (65.3) | 203 (64.4) | 255 (66.6) | 126 (63.0) | 332 (66.7) | 205 (66.8) | 222 (64.0) | 193 (66.8) | 265 (64.8) |
| Missing | 12 (1.7) | 0 (0.0) | 12 (1.9) | 2 (5.0) | 10 (1.5) | 2 (0.6) | 10 (2.6) | 0 (0.0) | 12 (2.4) | 7 (2.3) | 4 (1.2) | 2 (0.7) | 10 (2.4) |
| Daytime dysfunction |  |  |  |  |  |  |  |  |  |  |  |  |  |
| Yes | 10 (1.4) | 1 (1.2) | 9 (1.5) | 1 (2.5) | 9 (1.4) | 3 (1.0) | 7 (1.8) | 3 (1.5) | 7 (1.4) | 1 (0.3) | 8 (2.3) | 3 (1.0) | 7 (1.7) |
| No | 673 (96.4) | 81 (98.8) | 592 (96.1) | 37 (92.5) | 636 (96.7) | 306 (97.1) | 367 (95.8) | 196 (98.0) | 477 (95.8) | 299 (97.4) | 331 (95.4) | 282 (97.6) | 391 (95.6) |
| Missing | 15 (2.1) | 0 (0.0) | 15 (2.4) | 2 (5.0) | 13 (2.0) | 6 (1.9) | 9 (2.3) | 1 (0.5) | 14 (2.8) | 7 (2.3) | 8 (2.3) | 4 (1.4) | 11 (2.7) |
| Diagnosed insomnia |  |  |  |  |  |  |  |  |  |  |  |  |  |
| Yes | 17 (2.4) | 3 (3.7) | 14 (2.3) | 0 (0.0) | 17 (2.6) | 8 (2.5) | 9 (2.3) | 4 (2.0) | 13 (2.6) | 9 (2.9) | 7 (2.0) | 8 (2.8) | 9 (2.2) |
| No | 674 (96.6) | 79 (96.3) | 595 (96.6) | 39 (97.5) | 635 (96.5) | 305 (96.8) | 369 (96.3) | 196 (98.0) | 478 (96.0) | 294 (95.8) | 337 (97.1) | 279 (96.5) | 395 (96.6) |
| Missing | 7 (1.0) | 0 (0.0) | 7 (1.1) | 1 (2.5) | 6 (0.9) | 2 (0.6) | 5 (1.3) | 0 (0.0) | 7 (1.4) | 4 (1.3) | 3 (0.9) | 2 (0.7) | 5 (1.2) |
| Diagnosed sleep apnea |  |  |  |  |  |  |  |  |  |  |  |  |  |
| Yes | 71 (10.2) | 6 (7.3) | 65 (10.6) | 1 (2.5) | 70 (10.6) | 26 (8.3) | 45 (11.7) | 12 (6.0) | 59 (11.8) | 36 (11.7) | 33 (9.5) | 23 (8.0) | 48 (11.7) |
| No | 620 (88.8) | 76 (92.7) | 544 (88.3) | 38 (95.0) | 582 (88.4) | 287 (91.1) | 333 (86.9) | 188 (94.0) | 432 (86.7) | 267 (87.0) | 311 (89.6) | 264 (91.3) | 356 (87.0) |
| Missing | 7 (1.0) | 0 (0.0) | 7 (1.1) | 1 (2.5) | 6 (0.9) | 2 (0.6) | 5 (1.3) | 0 (0.0) | 7 (1.4) | 4 (1.3) | 3 (0.9) | 2 (0.7) | 5 (1.2) |
| Cumulative poor sleep score<sup>10</sup> |  |  |  |  |  |  |  |  |  |  |  |  |  |
| High | 93 (13.3) | 9 (11.0) | 84 (13.6) | 3 (7.5) | 90 (13.7) | 48 (15.2) | 45 (11.7) | 24 (12.0) | 69 (13.9) | 39 (12.7) | 49 (14.1) | 38 (13.1) | 55 (13.4) |
| Low | 600 (86.0) | 73 (89.0) | 527 (85.6) | 36 (90.0) | 564 (85.7) | 266 (84.4) | 334 (87.2) | 176 (88.0) | 424 (85.1) | 266 (86.6) | 295 (85.0) | 250 (86.5) | 350 (85.6) |
| Missing | 5 (0.7) | 0 (0.0) | 5 (0.8) | 1 (2.5) | 4 (0.6) | 1 (0.3) | 4 (1.0) | 0 (0.0) | 5 (1.0) | 2 (0.7) | 3 (0.9) | 1 (0.3) | 4 (1.0) |
| Latent class of multidimensional sleep<sup>11,12</sup> |  |  |  |  |  |  |  |  |  |  |  |  |  |
| Favorable sleep | 535 (76.30) | 64 (77.9) | 470 (76.1) | 32 (80.9) | 503 (76.0) | 231 (73.0) | 304 (79.0) | 153 (75.9) | 382 (76.5) | 234 (76.1) | 268 (77.1) | 215 (74.2) | 320 (77.8) |
| Poor sleep | 166 (23.70) | 18 (22.1) | 148 (23.9) | 8 (19.1) | 159 (24.0) | 85 (27.0) | 81 (21.0) | 49 (24.1) | 118 (23.5) | 73 (23.9) | 80 (22.9) | 75 (25.8) | 91 (22.2) |
| **Suburban<sup>13</sup>** |  |  |  |  |  |  |  |  |  |  |  |  |  |
| **Characteristic** | **Total** | **Heating<sup>2</sup>** |  | **Cooling<sup>3</sup>** |  | **Moisture, mildew, or mold<sup>4</sup>** |  | **Renovations/repairs for anything other than moisture<sup>5</sup>** |  | **Pests<sup>6</sup>** |  | **Adverse housing conditions<sup>7</sup>** |  |
|  |  | **No** | **Yes** | **No** | **Yes** | **Yes** | **No** | **Yes** | **No** | **Yes** | **No** | **High** | **Low** |
| Total | 1,077 (35.5) | 28 (2.6) | 1,046 (97.4) | 22 (2.0) | 1,055 (98.0) | 462 (42.9) | 615 (57.1) | 315 (29.2) | 762 (70.8) | 457 (44.5) | 570 (55.5) | 387 (35.9) | 690 (64.1) |
| ***Sociodemographic characteristics*** |  |  |  |  |  |  |  |  |  |  |  |  |  |
| Age (years) | 51.5 ± 14.4 | 40.8 ± 13.8 | 51.6 ± 14.4 | 39.7 ± 12.9 | 51.5 ± 14.4 | 49.7 ± 15.9 | 49.8 ± 14.7 | 45.7 ± 14.5 | 53 ± 14.6 | 52.4 ± 15.4 | 52.3 ± 14.3 | 47.8 ± 15.5 | 51.4 ± 14.8 |
| Sex |  |  |  |  |  |  |  |  |  |  |  |  |  |
| Men | 369 (34.3) | 34 (41.5) | 357 (34.1) | 20 (50.0) | 359 (34.0) | 95 (30.2) | 210 (34.1) | 63 (31.5) | 259 (34.0) | 89 (29.0) | 202 (35.4) | 92 (31.8) | 234 (33.9) |
| Women | 705 (65.5) | 47 (57.3) | 686 (65.6) | 20 (50.0) | 693 (65.7) | 217 (68.9) | 403 (65.5) | 137 (68.5) | 502 (65.9) | 217 (70.7) | 365 (64.0) | 195 (67.5) | 453 (65.7) |
| Missing | 3 (0.3) | 1 (1.2) | 3 (0.3) | 0 (0.0) | 3 (0.3) | 3 (1.0) | 2 (0.3) | 0 (0.0) | 1 (0.1) | 1 (0.3) | 3 (0.5) | 2 (0.7) | 3 (0.4) |
| Race and ethnicity |  |  |  |  |  |  |  |  |  |  |  |  |  |
| Hispanic or Latino | 37 (3.4) | 6 (7.3) | 36 (3.4) | 2 (5.0) | 36 (3.4) | 7 (2.2) | 25 (4.1) | 9 (4.5) | 27 (3.5) | 15 (4.9) | 19 (3.3) | 8 (2.8) | 25 (3.6) |
| Non-Hispanic Black | 66 (6.1) | 9 (11.0) | 64 (6.1) | 6 (15.0) | 66 (6.3) | 59 (18.7) | 46 (7.5) | 29 (14.5) | 52 (6.8) | 62 (20.2) | 33 (5.8) | 52 (18.0) | 48 (7.0) |
| Non-Hispanic White | 902 (83.8) | 58 (70.7) | 875 (83.7) | 29 (72.5) | 883 (83.7) | 230 (73.0) | 500 (81.3) | 154 (77.0) | 634 (83.2) | 218 (71.0) | 483 (84.7) | 211 (73.0) | 569 (82.5) |
| Another race and ethnicity | 69 (6.4) | 9 (11.0) | 68 (6.5) | 3 (7.5) | 67 (6.4) | 17 (5.4) | 42 (6.8) | 8 (4.0) | 48 (6.3) | 11 (3.6) | 32 (5.6) | 17 (5.9) | 45 (6.5) |
| Missing | 3 (0.3) | 0 (0.0) | 3 (0.3) | 0 (0.0) | 3 (0.3) | 2 (0.6) | 2 (0.3) | 0 (0.0) | 1 (0.1) | 1 (0.3) | 3 (0.5) | 1 (0.3) | 3 (0.4) |
| Educational attainment |  |  |  |  |  |  |  |  |  |  |  |  |  |
| ≤ High School/GED | 21 (1.9) | 1 (1.2) | 21 (2.0) | 2 (5.0) | 21 (2.0) | 10 (3.2) | 14 (2.3) | 5 (2.5) | 17 (2.2) | 13 (4.2) | 9 (1.6) | 10 (3.5) | 17 (2.5) |
| Some college/technical or vocational degree | 142 (13.2) | 10 (12.2) | 136 (13.0) | 1 (2.5) | 139 (13.2) | 47 (14.9) | 95 (15.4) | 33 (16.5) | 104 (13.6) | 55 (17.9) | 84 (14.7) | 43 (14.9) | 99 (14.3) |
| ≥ Bachelor’s degree | 806 (74.8) | 59 (72.0) | 785 (75.0) | 33 (82.5) | 791 (75.0) | 210 (66.7) | 439 (71.4) | 149 (74.5) | 576 (75.6) | 205 (66.8) | 432 (75.8) | 199 (68.9) | 513 (74.3) |
| Missing | 108 (10.0) | 12 (14.6) | 104 (9.9) | 4 (10.0) | 104 (9.9) | 48 (15.2) | 67 (10.9) | 13 (6.5) | 65 (8.5) | 34 (11.1) | 45 (7.9) | 37 (12.8) | 61 (8.8) |
| Annual household income |  |  |  |  |  |  |  |  |  |  |  |  |  |
| <\$20,000 - \$49,999 | 202 (18.8) | 35 (42.7) | 193 (18.5) | 17 (42.5) | 194 (18.4) | 99 (31.4) | 127 (20.7) | 58 (29.0) | 151 (19.8) | 76 (24.8) | 116 (20.4) | 87 (30.1) | 148 (21.4) |
| \$50,0000 - \$79,999 | 253 (23.5) | 10 (12.2) | 249 (23.8) | 4 (10.0) | 251 (23.8) | 78 (24.8) | 154 (25.0) | 63 (31.5) | 190 (24.9) | 85 (27.7) | 141 (24.7) | 72 (24.9) | 178 (25.8) |
| ≥ \$80,000 | 498 (46.2) | 24 (29.3) | 484 (46.3) | 14 (35.0) | 491 (46.5) | 87 (27.6) | 259 (42.1) | 65 (32.5) | 343 (45.0) | 108 (35.2) | 260 (45.6) | 90 (31.1) | 292 (42.3) |
| Missing | 124 (11.5) | 13 (15.9) | 120 (11.5) | 5 (12.5) | 119 (11.3) | 51 (16.2) | 75 (12.2) | 14 (7.0) | 78 (10.2) | 38 (12.4) | 53 (9.3) | 40 (13.8) | 72 (10.4) |
| ***Residential characteristics*** |  |  |  |  |  |  |  |  |  |  |  |  |  |
| Type of current residence |  |  |  |  |  |  |  |  |  |  |  |  |  |
| Detached house | 875 (81.2) | 25 (30.5) | 853 (81.5) | 11 (27.5) | 859 (81.4) | 185 (58.7) | 491 (79.8) | 121 (60.5) | 610 (80.1) | 194 (63.2) | 464 (81.4) | 165 (57.1) | 543 (78.7) |
| Duplex/triplex or Row house/town house | 104 (9.7) | 15 (18.3) | 102 (9.8) | 9 (22.5) | 103 (9.8) | 54 (17.1) | 69 (11.2) | 28 (14.0) | 79 (10.4) | 44 (14.3) | 62 (10.9) | 40 (13.8) | 81 (11.7) |
| Apartment | 77 (7.1) | 40 (48.8) | 72 (6.9) | 18 (45.0) | 74 (7.0) | 68 (21.6) | 42 (6.8) | 43 (21.5) | 57 (7.5) | 57 (18.6) | 31 (5.4) | 75 (26.0) | 51 (7.4) |
| Mobile home / trailer | 10 (0.9) | 0 (0.0) | 9 (0.9) | 1 (2.5) | 10 (0.9) | 1 (0.3) | 6 (1.0) | 0 (0.0) | 9 (1.2) | 4 (1.3) | 7 (1.2) | 0 (0.0) | 8 (1.2) |
| Other type of residence | 10 (0.9) | 2 (2.4) | 9 (0.9) | 1 (2.5) | 8 (0.8) | 7 (2.2) | 6 (1.0) | 8 (4.0) | 7 (0.9) | 8 (2.6) | 6 (1.1) | 9 (3.1) | 6 (0.9) |
| Missing | 1 (0.1) | 0 (0.0) | 1 (0.1) | 0 (0.0) | 1 (0.1) | 0 (0.0) | 1 (0.2) | 0 (0.0) | 0 (0.0) | 0 (0.0) | 0 (0.0) | 0 (0.0) | 1 (0.1) |
| Duration of residency (months) | 138.3 ± 124.6 | 81.4 ± 121.9 | 139.8 ± 124.5 | 54.1 ± 87.5 | 138.1 ± 123.1 | 134.7 ± 128 | 117 ± 119.4 | 95.9 ± 111.6 | 150.8 ± 129.8 | 144.2 ± 125.7 | 138.1 ± 122.3 | 124.1 ± 126.5 | 130 ± 121.2 |
| ***Health behaviors and clinical characteristics*** |  |  |  |  |  |  |  |  |  |  |  |  |  |
| Current smoking |  |  |  |  |  |  |  |  |  |  |  |  |  |
| Yes | 51 (4.7) | 5 (6.1) | 49 (4.7) | 2 (5.0) | 51 (4.8) | 18 (5.7) | 32 (5.2) | 13 (6.5) | 35 (4.6) | 14 (4.6) | 27 (4.7) | 16 (5.5) | 37 (5.4) |
| No | 920 (85.4) | 65 (79.3) | 894 (85.5) | 34 (85.0) | 902 (85.5) | 250 (79.4) | 517 (84.1) | 174 (87.0) | 663 (87.0) | 258 (84.0) | 499 (87.5) | 236 (81.7) | 593 (85.9) |
| Missing | 106 (9.8) | 12 (14.6) | 103 (9.8) | 4 (10.0) | 102 (9.7) | 47 (14.9) | 66 (10.7) | 13 (6.5) | 64 (8.4) | 35 (11.4) | 44 (7.7) | 37 (12.8) | 60 (8.7) |
| Current alcohol use |  |  |  |  |  |  |  |  |  |  |  |  |  |
| Yes | 717 (66.6) | 59 (72.0) | 698 (66.7) | 32 (80.0) | 706 (66.9) | 181 (57.5) | 417 (67.8) | 136 (68.0) | 511 (67.1) | 182 (59.3) | 380 (66.7) | 181 (62.6) | 473 (68.6) |
| No | 208 (19.3) | 9 (11.0) | 200 (19.1) | 2 (5.0) | 201 (19.1) | 73 (23.2) | 111 (18.0) | 39 (19.5) | 156 (20.5) | 74 (24.1) | 124 (21.8) | 55 (19.0) | 130 (18.8) |
| Missing | 152 (14.1) | 14 (17.1) | 148 (14.1) | 6 (15.0) | 148 (14.0) | 61 (19.4) | 87 (14.1) | 25 (12.5) | 95 (12.5) | 51 (16.6) | 66 (11.6) | 53 (18.3) | 87 (12.6) |
| Body Mass Index (BMI, kg/m<sup>2</sup>) |  |  |  |  |  |  |  |  |  |  |  |  |  |
| Underweight (<18.5 kg/m<sup>2</sup>) | 20 (1.9) | 2 (2.4) | 20 (1.9) | 0 (0.0) | 20 (1.9) | 1 (0.3) | 8 (1.3) | 3 (1.5) | 16 (2.1) | 1 (0.3) | 12 (2.1) | 2 (0.7) | 12 (1.7) |
| Recommended weight (18.5 - < 25 kg/m<sup>2</sup>) | 410 (38.1) | 35 (42.7) | 398 (38.0) | 26 (65.0) | 400 (37.9) | 106 (33.7) | 235 (38.2) | 89 (44.5) | 291 (38.2) | 101 (32.9) | 232 (40.7) | 109 (37.7) | 273 (39.6) |
| Overweight (25 - < 30 kg/m<sup>2</sup>) | 297 (27.6) | 18 (22.0) | 288 (27.5) | 6 (15.0) | 293 (27.8) | 73 (23.2) | 179 (29.1) | 57 (28.5) | 213 (28.0) | 81 (26.4) | 165 (28.9) | 68 (23.5) | 198 (28.7) |
| Obesity (≥ 30 kg/m<sup>2</sup>) | 241 (22.4) | 14 (17.1) | 234 (22.4) | 3 (7.5) | 238 (22.6) | 86 (27.3) | 126 (20.5) | 38 (19.0) | 175 (23.0) | 89 (29.0) | 114 (20.0) | 71 (24.6) | 145 (21.0) |
| Missing | 109 (10.1) | 13 (15.9) | 106 (10.1) | 5 (12.5) | 104 (9.9) | 49 (15.6) | 67 (10.9) | 13 (6.5) | 67 (8.8) | 35 (11.4) | 47 (8.2) | 39 (13.5) | 62 (9.0) |
| Sleep medication use |  |  |  |  |  |  |  |  |  |  |  |  |  |
| Yes | 114 (10.6) | 4 (4.9) | 110 (10.5) | 2 (5.0) | 113 (10.7) | 36 (11.4) | 58 (9.4) | 21 (10.5) | 80 (10.5) | 45 (14.7) | 54 (9.5) | 35 (12.1) | 64 (9.3) |
| No | 956 (88.8) | 77 (93.9) | 929 (88.8) | 37 (92.5) | 935 (88.6) | 275 (87.3) | 554 (90.1) | 177 (88.5) | 676 (88.7) | 256 (83.4) | 512 (89.8) | 250 (86.5) | 621 (90.0) |
| Missing | 7 (0.6) | 1 (1.2) | 7 (0.7) | 1 (2.5) | 7 (0.7) | 4 (1.3) | 3 (0.5) | 2 (1.0) | 6 (0.8) | 6 (2.0) | 4 (0.7) | 4 (1.4) | 5 (0.7) |
| Physical activity<sup>9</sup> |  |  |  |  |  |  |  |  |  |  |  |  |  |
| Met physical activity guidelines | 191 (17.7) | 18 (22.0) | 185 (17.7) | 13 (32.5) | 185 (17.5) | 42 (13.3) | 125 (20.3) | 31 (15.5) | 126 (16.5) | 38 (12.4) | 103 (18.1) | 38 (13.1) | 127 (18.4) |
| Some physical activity | 823 (76.4) | 60 (73.2) | 801 (76.6) | 25 (62.5) | 807 (76.5) | 251 (79.7) | 456 (74.1) | 160 (80.0) | 592 (77.7) | 241 (78.5) | 432 (75.8) | 231 (79.9) | 523 (75.8) |
| No physical activity | 58 (5.4) | 3 (3.7) | 56 (5.4) | 2 (5.0) | 58 (5.5) | 20 (6.3) | 32 (5.2) | 9 (4.5) | 41 (5.4) | 26 (8.5) | 32 (5.6) | 18 (6.2) | 38 (5.5) |
| Missing | 5 (0.5) | 1 (1.2) | 4 (0.4) | 0 (0.0) | 5 (0.5) | 2 (0.6) | 2 (0.3) | 0 (0.0) | 3 (0.4) | 2 (0.7) | 3 (0.5) | 2 (0.7) | 2 (0.3) |
| ***Sleep health dimensions*** |  |  |  |  |  |  |  |  |  |  |  |  |  |
| Sleep duration |  |  |  |  |  |  |  |  |  |  |  |  |  |
| Short (< 7 hrs) | 378 (35.1) | 32 (39.0) | 365 (34.9) | 18 (45.0) | 371 (35.2) | 118 (37.5) | 219 (35.6) | 77 (38.5) | 261 (34.3) | 125 (40.7) | 199 (34.9) | 117 (40.5) | 232 (33.6) |
| Recommended (≥7 hrs) | 694 (64.4) | 50 (61.0) | 676 (64.6) | 21 (52.5) | 679 (64.4) | 196 (62.2) | 394 (64.1) | 123 (61.5) | 497 (65.2) | 180 (58.6) | 368 (64.6) | 171 (59.2) | 455 (65.9) |
| Missing | 5 (0.5) | 0 (0.0) | 5 (0.5) | 1 (2.5) | 5 (0.5) | 1 (0.3) | 2 (0.3) | 0 (0.0) | 4 (0.5) | 2 (0.7) | 3 (0.5) | 1 (0.3) | 3 (0.4) |
| Long sleep onset latency |  |  |  |  |  |  |  |  |  |  |  |  |  |
| Yes | 273 (25.3) | 25 (30.5) | 261 (25.0) | 11 (27.5) | 269 (25.5) | 115 (36.5) | 153 (24.9) | 70 (35.0) | 188 (24.7) | 99 (32.2) | 130 (22.8) | 100 (34.6) | 167 (24.2) |
| No | 798 (74.1) | 57 (69.5) | 779 (74.5) | 28 (70.0) | 780 (73.9) | 199 (63.2) | 459 (74.6) | 130 (65.0) | 569 (74.7) | 206 (67.1) | 436 (76.5) | 188 (65.1) | 519 (75.2) |
| Missing | 6 (0.6) | 0 (0.0) | 6 (0.6) | 1 (2.5) | 6 (0.6) | 1 (0.3) | 3 (0.5) | 0 (0.0) | 5 (0.7) | 2 (0.7) | 4 (0.7) | 1 (0.3) | 4 (0.6) |
| Sleep maintenance difficulty |  |  |  |  |  |  |  |  |  |  |  |  |  |
| Yes | 351 (32.6) | 19 (23.2) | 341 (32.6) | 10 (25.0) | 342 (32.4) | 110 (34.9) | 191 (31.1) | 74 (37.0) | 244 (32.0) | 95 (30.9) | 189 (33.2) | 94 (32.5) | 215 (31.2) |
| No | 716 (66.5) | 63 (76.8) | 695 (66.4) | 28 (70.0) | 704 (66.7) | 203 (64.4) | 421 (68.5) | 126 (63.0) | 509 (66.8) | 205 (66.8) | 376 (66.0) | 193 (66.8) | 470 (68.1) |
| Missing | 10 (0.9) | 0 (0.0) | 10 (1.0) | 2 (5.0) | 9 (0.9) | 2 (0.6) | 3 (0.5) | 0 (0.0) | 9 (1.2) | 7 (2.3) | 5 (0.9) | 2 (0.7) | 5 (0.7) |
| Daytime dysfunction |  |  |  |  |  |  |  |  |  |  |  |  |  |
| Yes | 12 (1.1) | 1 (1.2) | 12 (1.1) | 1 (2.5) | 12 (1.1) | 3 (1.0) | 6 (1.0) | 3 (1.5) | 7 (0.9) | 1 (0.3) | 9 (1.6) | 3 (1.0) | 8 (1.2) |
| No | 1,055 (98.0) | 81 (98.8) | 1,024 (97.9) | 37 (92.5) | 1,033 (97.9) | 306 (97.1) | 605 (98.4) | 196 (98.0) | 749 (98.3) | 299 (97.4) | 556 (97.5) | 282 (97.6) | 676 (98.0) |
| Missing | 10 (0.9) | 0 (0.0) | 10 (1.0) | 2 (5.0) | 10 (0.9) | 6 (1.9) | 4 (0.7) | 1 (0.5) | 6 (0.8) | 7 (2.3) | 5 (0.9) | 4 (1.4) | 6 (0.9) |
| Diagnosed insomnia |  |  |  |  |  |  |  |  |  |  |  |  |  |
| Yes | 25 (2.3) | 3 (3.7) | 22 (2.1) | 0 (0.0) | 25 (2.4) | 8 (2.5) | 11 (1.8) | 4 (2.0) | 19 (2.5) | 9 (2.9) | 14 (2.5) | 8 (2.8) | 16 (2.3) |
| No | 1,046 (97.1) | 79 (96.3) | 1,018 (97.3) | 39 (97.5) | 1,024 (97.1) | 305 (96.8) | 601 (97.7) | 196 (98.0) | 738 (96.9) | 294 (95.8) | 552 (96.8) | 279 (96.5) | 670 (97.1) |
| Missing | 6 (0.6) | 0 (0.0) | 6 (0.6) | 1 (2.5) | 6 (0.6) | 2 (0.6) | 3 (0.5) | 0 (0.0) | 5 (0.7) | 4 (1.3) | 4 (0.7) | 2 (0.7) | 4 (0.6) |
| Diagnosed sleep apnea |  |  |  |  |  |  |  |  |  |  |  |  |  |
| Yes | 115 (10.7) | 6 (7.3) | 113 (10.8) | 1 (2.5) | 113 (10.7) | 26 (8.3) | 61 (9.9) | 12 (6.0) | 86 (11.3) | 36 (11.7) | 60 (10.5) | 23 (8.0) | 76 (11.0) |
| No | 956 (88.8) | 76 (92.7) | 927 (88.6) | 38 (95.0) | 936 (88.7) | 287 (91.1) | 551 (89.6) | 188 (94.0) | 671 (88.1) | 267 (87.0) | 506 (88.8) | 264 (91.3) | 610 (88.4) |
| Missing | 6 (0.6) | 0 (0.0) | 6 (0.6) | 1 (2.5) | 6 (0.6) | 2 (0.6) | 3 (0.5) | 0 (0.0) | 5 (0.7) | 4 (1.3) | 4 (0.7) | 2 (0.7) | 4 (0.6) |
| Cumulative poor sleep score<sup>10</sup> |  |  |  |  |  |  |  |  |  |  |  |  |  |
| High | 100 (9.3) | 9 (11.0) | 95 (9.1) | 3 (7.5) | 99 (9.4) | 48 (15.2) | 63 (10.2) | 24 (12.0) | 70 (9.2) | 39 (12.7) | 54 (9.5) | 38 (13.1) | 64 (9.3) |
| Low | 972 (90.3) | 73 (89.0) | 946 (90.4) | 36 (90.0) | 951 (90.1) | 266 (84.4) | 550 (89.4) | 176 (88.0) | 688 (90.3) | 266 (86.6) | 513 (90.0) | 250 (86.5) | 623 (90.3) |
| Missing | 5 (0.5) | 0 (0.0) | 5 (0.5) | 1 (2.5) | 5 (0.5) | 1 (0.3) | 2 (0.3) | 0 (0.0) | 4 (0.5) | 2 (0.7) | 3 (0.5) | 1 (0.3) | 3 (0.4) |
| Latent class of multidimensional sleep<sup>11,12</sup> |  |  |  |  |  |  |  |  |  |  |  |  |  |
| Favorable sleep | 895 (82.80) | 64 (77.9) | 871 (83.0) | 32 (80.9) | 876 (82.7) | 231 (73.0) | 509 (82.1) | 153 (75.9) | 637 (83.3) | 234 (76.1) | 481 (84.3) | 215 (74.2) | 576 (83.0) |
| Poor sleep | 186 (17.20) | 18 (22.1) | 178 (17.0) | 8 (19.1) | 183 (17.3) | 85 (27.0) | 111 (17.9) | 49 (24.1) | 128 (16.7) | 73 (23.9) | 90 (15.7) | 75 (25.8) | 118 (17.0) |
| **Smalltown<sup>14</sup>** |  |  |  |  |  |  |  |  |  |  |  |  |  |
| **Characteristic** | **Total** | **Heating<sup>2</sup>** |  | **Cooling<sup>3</sup>** |  | **Moisture, mildew, or mold<sup>4</sup>** |  | **Renovations/repairs for anything other than moisture<sup>5</sup>** |  | **Pests<sup>6</sup>** |  | **Adverse housing conditions<sup>7</sup>** |  |
|  |  | **No** | **Yes** | **No** | **Yes** | **Yes** | **No** | **Yes** | **No** | **Yes** | **No** | **High** | **Low** |
| Total | 664 (21.9) | 44 (6.6) | 618 (93.4) | 30 (4.5) | 634 (95.5) | 294 (44.3) | 370 (55.7) | 201 (30.3) | 463 (69.7) | 293 (45.5) | 351 (54.5) | 270 (40.7) | 394 (59.3) |
| ***Sociodemographic characteristics*** |  |  |  |  |  |  |  |  |  |  |  |  |  |
| Age (years) | 56.4 ± 13.7 | 57.2 ± 14 | 56.3 ± 13.7 | 54.9 ± 16.4 | 56.5 ± 13.5 | 56.7 ± 13.2 | 56.1 ± 14 | 53.8 ± 13.3 | 57.5 ± 13.7 | 56.2 ± 13.9 | 56.6 ± 13.2 | 55.4 ± 13.7 | 57.1 ± 13.6 |
| Sex |  |  |  |  |  |  |  |  |  |  |  |  |  |
| Men | 186 (28.0) | 9 (20.5) | 177 (28.6) | 10 (33.3) | 176 (27.8) | 65 (22.1) | 121 (32.7) | 46 (22.9) | 140 (30.2) | 79 (27.0) | 102 (29.1) | 63 (23.3) | 123 (31.2) |
| Women | 476 (71.7) | 34 (77.3) | 440 (71.2) | 20 (66.7) | 456 (71.9) | 228 (77.6) | 248 (67.0) | 155 (77.1) | 321 (69.3) | 214 (73.0) | 247 (70.4) | 207 (76.7) | 269 (68.3) |
| Missing | 2 (0.3) | 1 (2.3) | 1 (0.2) | 0 (0.0) | 2 (0.3) | 1 (0.3) | 1 (0.3) | 0 (0.0) | 2 (0.4) | 0 (0.0) | 2 (0.6) | 0 (0.0) | 2 (0.5) |
| Race and ethnicity |  |  |  |  |  |  |  |  |  |  |  |  |  |
| Hispanic or Latino | 12 (1.8) | 1 (2.3) | 11 (1.8) | 1 (3.3) | 11 (1.7) | 4 (1.4) | 8 (2.2) | 6 (3.0) | 6 (1.3) | 8 (2.7) | 4 (1.1) | 6 (2.2) | 6 (1.5) |
| Non-Hispanic Black | 58 (8.7) | 1 (2.3) | 56 (9.1) | 0 (0.0) | 58 (9.1) | 24 (8.2) | 34 (9.2) | 15 (7.5) | 43 (9.3) | 25 (8.5) | 29 (8.3) | 21 (7.8) | 37 (9.4) |
| Non-Hispanic White | 554 (83.4) | 39 (88.6) | 514 (83.2) | 26 (86.7) | 528 (83.3) | 248 (84.4) | 306 (82.7) | 166 (82.6) | 388 (83.8) | 247 (84.3) | 292 (83.2) | 227 (84.1) | 327 (83.0) |
| Another race and ethnicity | 38 (5.7) | 3 (6.8) | 35 (5.7) | 3 (10.0) | 35 (5.5) | 16 (5.4) | 22 (5.9) | 14 (7.0) | 24 (5.2) | 12 (4.1) | 25 (7.1) | 15 (5.6) | 23 (5.8) |
| Missing | 2 (0.3) | 0 (0.0) | 2 (0.3) | 0 (0.0) | 2 (0.3) | 2 (0.7) | 0 (0.0) | 0 (0.0) | 2 (0.4) | 1 (0.3) | 1 (0.3) | 1 (0.4) | 1 (0.3) |
| Educational attainment |  |  |  |  |  |  |  |  |  |  |  |  |  |
| ≤ High School/GED | 45 (6.8) | 4 (9.1) | 41 (6.6) | 1 (3.3) | 44 (6.9) | 12 (4.1) | 33 (8.9) | 13 (6.5) | 32 (6.9) | 14 (4.8) | 31 (8.8) | 11 (4.1) | 34 (8.6) |
| Some college/technical or vocational degree | 159 (23.9) | 12 (27.3) | 146 (23.6) | 4 (13.3) | 155 (24.4) | 75 (25.5) | 84 (22.7) | 46 (22.9) | 113 (24.4) | 84 (28.7) | 72 (20.5) | 67 (24.8) | 92 (23.4) |
| ≥ Bachelor’s degree | 406 (61.1) | 25 (56.8) | 380 (61.5) | 22 (73.3) | 384 (60.6) | 179 (60.9) | 227 (61.4) | 121 (60.2) | 285 (61.6) | 170 (58.0) | 221 (63.0) | 165 (61.1) | 241 (61.2) |
| Missing | 54 (8.1) | 3 (6.8) | 51 (8.3) | 3 (10.0) | 51 (8.0) | 28 (9.5) | 26 (7.0) | 21 (10.4) | 33 (7.1) | 25 (8.5) | 27 (7.7) | 27 (10.0) | 27 (6.9) |
| Annual household income |  |  |  |  |  |  |  |  |  |  |  |  |  |
| <\$20,000 - \$49,999 | 172 (25.9) | 17 (38.6) | 155 (25.1) | 8 (26.7) | 164 (25.9) | 75 (25.5) | 97 (26.2) | 38 (18.9) | 134 (28.9) | 64 (21.8) | 101 (28.8) | 62 (23.0) | 110 (27.9) |
| \$50,0000 - \$79,999 | 162 (24.4) | 6 (13.6) | 155 (25.1) | 7 (23.3) | 155 (24.4) | 76 (25.9) | 86 (23.2) | 54 (26.9) | 108 (23.3) | 68 (23.2) | 89 (25.4) | 65 (24.1) | 97 (24.6) |
| ≥ \$80,000 | 264 (39.8) | 18 (40.9) | 245 (39.6) | 12 (40.0) | 252 (39.7) | 111 (37.8) | 153 (41.4) | 87 (43.3) | 177 (38.2) | 132 (45.1) | 127 (36.2) | 114 (42.2) | 150 (38.1) |
| Missing | 66 (9.9) | 3 (6.8) | 63 (10.2) | 3 (10.0) | 63 (9.9) | 32 (10.9) | 34 (9.2) | 22 (10.9) | 44 (9.5) | 29 (9.9) | 34 (9.7) | 29 (10.7) | 37 (9.4) |
| ***Residential characteristics*** |  |  |  |  |  |  |  |  |  |  |  |  |  |
| Type of current residence |  |  |  |  |  |  |  |  |  |  |  |  |  |
| Detached house | 519 (78.2) | 33 (75.0) | 484 (78.3) | 23 (76.7) | 496 (78.2) | 238 (81.0) | 281 (75.9) | 167 (83.1) | 352 (76.0) | 241 (82.3) | 268 (76.4) | 223 (82.6) | 296 (75.1) |
| Duplex/triplex or Row house/town house | 55 (8.3) | 6 (13.6) | 49 (7.9) | 4 (13.3) | 51 (8.0) | 20 (6.8) | 35 (9.5) | 15 (7.5) | 40 (8.6) | 18 (6.1) | 33 (9.4) | 20 (7.4) | 35 (8.9) |
| Apartment | 48 (7.2) | 2 (4.5) | 46 (7.4) | 1 (3.3) | 47 (7.4) | 15 (5.1) | 33 (8.9) | 10 (5.0) | 38 (8.2) | 16 (5.5) | 26 (7.4) | 9 (3.3) | 39 (9.9) |
| Mobile home / trailer | 24 (3.6) | 2 (4.5) | 22 (3.6) | 0 (0.0) | 24 (3.8) | 15 (5.1) | 9 (2.4) | 4 (2.0) | 20 (4.3) | 9 (3.1) | 15 (4.3) | 9 (3.3) | 15 (3.8) |
| Other type of residence | 17 (2.6) | 1 (2.3) | 16 (2.6) | 2 (6.7) | 15 (2.4) | 6 (2.0) | 11 (3.0) | 4 (2.0) | 13 (2.8) | 8 (2.7) | 9 (2.6) | 8 (3.0) | 9 (2.3) |
| Missing | 1 (0.2) | 0 (0.0) | 1 (0.2) | 0 (0.0) | 1 (0.2) | 0 (0.0) | 1 (0.3) | 1 (0.5) | 0 (0.0) | 1 (0.3) | 0 (0.0) | 1 (0.4) | 0 (0.0) |
| Duration of residency (months) | 153.7 ± 141.2 | 151.5 ± 156.4 | 153.5 ± 140.3 | 95.4 ± 136.4 | 156.3 ± 141 | 184.1 ± 144 | 130 ± 134.6 | 139.3 ± 131 | 160 ± 145.2 | 171.9 ± 148 | 144 ± 135.2 | 153.7 ± 141.2 | 151.5 ± 156.4 |
| ***Health behaviors and clinical characteristics*** |  |  |  |  |  |  |  |  |  |  |  |  |  |
| Current smoking |  |  |  |  |  |  |  |  |  |  |  |  |  |
| Yes | 45 (6.8) | 4 (9.1) | 41 (6.6) | 0 (0.0) | 45 (7.1) | 21 (7.1) | 24 (6.5) | 13 (6.5) | 32 (6.9) | 14 (4.8) | 30 (8.5) | 13 (4.8) | 32 (8.1) |
| No | 561 (84.5) | 36 (81.8) | 523 (84.6) | 26 (86.7) | 535 (84.4) | 245 (83.3) | 316 (85.4) | 165 (82.1) | 396 (85.5) | 253 (86.3) | 291 (82.9) | 228 (84.4) | 333 (84.5) |
| Missing | 58 (8.7) | 4 (9.1) | 54 (8.7) | 4 (13.3) | 54 (8.5) | 28 (9.5) | 30 (8.1) | 23 (11.4) | 35 (7.6) | 26 (8.9) | 30 (8.5) | 29 (10.7) | 29 (7.4) |
| Current alcohol use |  |  |  |  |  |  |  |  |  |  |  |  |  |
| Yes | 402 (60.5) | 24 (54.5) | 378 (61.2) | 17 (56.7) | 385 (60.7) | 170 (57.8) | 232 (62.7) | 116 (57.7) | 286 (61.8) | 170 (58.0) | 220 (62.7) | 146 (54.1) | 256 (65.0) |
| No | 167 (25.2) | 15 (34.1) | 150 (24.3) | 9 (30.0) | 158 (24.9) | 78 (26.5) | 89 (24.1) | 49 (24.4) | 118 (25.5) | 81 (27.6) | 82 (23.4) | 81 (30.0) | 86 (21.8) |
| Missing | 95 (14.3) | 5 (11.4) | 90 (14.6) | 4 (13.3) | 91 (14.4) | 46 (15.6) | 49 (13.2) | 36 (17.9) | 59 (12.7) | 42 (14.3) | 49 (14.0) | 43 (15.9) | 52 (13.2) |
| Body Mass Index (BMI, kg/m<sup>2</sup>) |  |  |  |  |  |  |  |  |  |  |  |  |  |
| Underweight (<18.5 kg/m<sup>2</sup>) | 10 (1.5) | 2 (4.5) | 8 (1.3) | 2 (6.7) | 8 (1.3) | 5 (1.7) | 5 (1.4) | 3 (1.5) | 7 (1.5) | 1 (0.3) | 8 (2.3) | 3 (1.1) | 7 (1.8) |
| Recommended weight (18.5 - < 25 kg/m<sup>2</sup>) | 217 (32.7) | 11 (25.0) | 206 (33.3) | 10 (33.3) | 207 (32.6) | 98 (33.3) | 119 (32.2) | 66 (32.8) | 151 (32.6) | 94 (32.1) | 117 (33.3) | 85 (31.5) | 132 (33.5) |
| Overweight (25 - < 30 kg/m<sup>2</sup>) | 194 (29.2) | 17 (38.6) | 176 (28.5) | 11 (36.7) | 183 (28.9) | 81 (27.6) | 113 (30.5) | 59 (29.4) | 135 (29.2) | 90 (30.7) | 100 (28.5) | 85 (31.5) | 109 (27.7) |
| Obesity (≥ 30 kg/m<sup>2</sup>) | 185 (27.9) | 11 (25.0) | 173 (28.0) | 4 (13.3) | 181 (28.5) | 81 (27.6) | 104 (28.1) | 50 (24.9) | 135 (29.2) | 81 (27.6) | 98 (27.9) | 69 (25.6) | 116 (29.4) |
| Missing | 58 (8.7) | 3 (6.8) | 55 (8.9) | 3 (10.0) | 55 (8.7) | 29 (9.9) | 29 (7.8) | 23 (11.4) | 35 (7.6) | 27 (9.2) | 28 (8.0) | 28 (10.4) | 30 (7.6) |
| Sleep medication use |  |  |  |  |  |  |  |  |  |  |  |  |  |
| Yes | 103 (15.5) | 3 (6.8) | 99 (16.0) | 1 (3.3) | 102 (16.1) | 48 (16.3) | 55 (14.9) | 40 (19.9) | 63 (13.6) | 45 (15.4) | 57 (16.2) | 40 (14.8) | 63 (16.0) |
| No | 549 (82.7) | 40 (90.9) | 508 (82.2) | 27 (90.0) | 522 (82.3) | 241 (82.0) | 308 (83.2) | 157 (78.1) | 392 (84.7) | 245 (83.6) | 285 (81.2) | 224 (83.0) | 325 (82.5) |
| Missing | 12 (1.8) | 1 (2.3) | 11 (1.8) | 2 (6.7) | 10 (1.6) | 5 (1.7) | 7 (1.9) | 4 (2.0) | 8 (1.7) | 3 (1.0) | 9 (2.6) | 6 (2.2) | 6 (1.5) |
| Physical activity<sup>9</sup> |  |  |  |  |  |  |  |  |  |  |  |  |  |
| Met physical activity guidelines | 102 (15.4) | 8 (18.2) | 94 (15.2) | 8 (26.7) | 94 (14.8) | 50 (17.0) | 52 (14.1) | 26 (12.9) | 76 (16.4) | 43 (14.7) | 55 (15.7) | 43 (15.9) | 59 (15.0) |
| Some physical activity | 510 (76.8) | 33 (75.0) | 475 (76.9) | 20 (66.7) | 490 (77.3) | 222 (75.5) | 288 (77.8) | 163 (81.1) | 347 (74.9) | 233 (79.5) | 262 (74.6) | 211 (78.1) | 299 (75.9) |
| No physical activity | 50 (7.5) | 3 (6.8) | 47 (7.6) | 2 (6.7) | 48 (7.6) | 20 (6.8) | 30 (8.1) | 10 (5.0) | 40 (8.6) | 16 (5.5) | 33 (9.4) | 14 (5.2) | 36 (9.1) |
| Missing | 2 (0.3) | 0 (0.0) | 2 (0.3) | 0 (0.0) | 2 (0.3) | 2 (0.7) | 0 (0.0) | 2 (1.0) | 0 (0.0) | 1 (0.3) | 1 (0.3) | 2 (0.7) | 0 (0.0) |
| ***Sleep health dimensions*** |  |  |  |  |  |  |  |  |  |  |  |  |  |
| Sleep duration |  |  |  |  |  |  |  |  |  |  |  |  |  |
| Short (< 7 hrs) | 233 (35.1) | 14 (31.8) | 219 (35.4) | 7 (23.3) | 226 (35.6) | 109 (37.1) | 124 (33.5) | 64 (31.8) | 169 (36.5) | 108 (36.9) | 117 (33.3) | 94 (34.8) | 139 (35.3) |
| Recommended (≥7 hrs) | 428 (64.5) | 30 (68.2) | 396 (64.1) | 23 (76.7) | 405 (63.9) | 183 (62.2) | 245 (66.2) | 135 (67.2) | 293 (63.3) | 184 (62.8) | 232 (66.1) | 174 (64.4) | 254 (64.5) |
| Missing | 3 (0.5) | 0 (0.0) | 3 (0.5) | 0 (0.0) | 3 (0.5) | 2 (0.7) | 1 (0.3) | 2 (1.0) | 1 (0.2) | 1 (0.3) | 2 (0.6) | 2 (0.7) | 1 (0.3) |
| Long sleep onset latency |  |  |  |  |  |  |  |  |  |  |  |  |  |
| Yes | 191 (28.8) | 13 (29.5) | 177 (28.6) | 5 (16.7) | 186 (29.3) | 85 (28.9) | 106 (28.6) | 58 (28.9) | 133 (28.7) | 90 (30.7) | 95 (27.1) | 85 (31.5) | 106 (26.9) |
| No | 470 (70.8) | 31 (70.5) | 438 (70.9) | 25 (83.3) | 445 (70.2) | 207 (70.4) | 263 (71.1) | 141 (70.1) | 329 (71.1) | 202 (68.9) | 254 (72.4) | 183 (67.8) | 287 (72.8) |
| Missing | 3 (0.5) | 0 (0.0) | 3 (0.5) | 0 (0.0) | 3 (0.5) | 2 (0.7) | 1 (0.3) | 2 (1.0) | 1 (0.2) | 1 (0.3) | 2 (0.6) | 2 (0.7) | 1 (0.3) |
| Sleep maintenance difficulty |  |  |  |  |  |  |  |  |  |  |  |  |  |
| Yes | 217 (32.7) | 16 (36.4) | 201 (32.5) | 9 (30.0) | 208 (32.8) | 102 (34.7) | 115 (31.1) | 61 (30.3) | 156 (33.7) | 91 (31.1) | 120 (34.2) | 85 (31.5) | 132 (33.5) |
| No | 439 (66.1) | 28 (63.6) | 409 (66.2) | 20 (66.7) | 419 (66.1) | 189 (64.3) | 250 (67.6) | 138 (68.7) | 301 (65.0) | 201 (68.6) | 224 (63.8) | 182 (67.4) | 257 (65.2) |
| Missing | 8 (1.2) | 0 (0.0) | 8 (1.3) | 1 (3.3) | 7 (1.1) | 3 (1.0) | 5 (1.4) | 2 (1.0) | 6 (1.3) | 1 (0.3) | 7 (2.0) | 3 (1.1) | 5 (1.3) |
| Daytime dysfunction |  |  |  |  |  |  |  |  |  |  |  |  |  |
| Yes | 16 (2.4) | 0 (0.0) | 16 (2.6) | 1 (3.3) | 15 (2.4) | 10 (3.4) | 6 (1.6) | 6 (3.0) | 10 (2.2) | 9 (3.1) | 7 (2.0) | 9 (3.3) | 7 (1.8) |
| No | 637 (95.9) | 42 (95.5) | 594 (96.1) | 28 (93.3) | 609 (96.1) | 278 (94.6) | 359 (97.0) | 191 (95.0) | 446 (96.3) | 281 (95.9) | 336 (95.7) | 256 (94.8) | 381 (96.7) |
| Missing | 11 (1.7) | 2 (4.5) | 8 (1.3) | 1 (3.3) | 10 (1.6) | 6 (2.0) | 5 (1.4) | 4 (2.0) | 7 (1.5) | 3 (1.0) | 8 (2.3) | 5 (1.9) | 6 (1.5) |
| Diagnosed insomnia |  |  |  |  |  |  |  |  |  |  |  |  |  |
| Yes | 24 (3.6) | 0 (0.0) | 24 (3.9) | 0 (0.0) | 24 (3.8) | 12 (4.1) | 12 (3.2) | 6 (3.0) | 18 (3.9) | 11 (3.8) | 13 (3.7) | 9 (3.3) | 15 (3.8) |
| No | 634 (95.5) | 44 (100.0) | 588 (95.1) | 29 (96.7) | 605 (95.4) | 279 (94.9) | 355 (95.9) | 193 (96.0) | 441 (95.2) | 280 (95.6) | 334 (95.2) | 258 (95.6) | 376 (95.4) |
| Missing | 6 (0.9) | 0 (0.0) | 6 (1.0) | 1 (3.3) | 5 (0.8) | 3 (1.0) | 3 (0.8) | 2 (1.0) | 4 (0.9) | 2 (0.7) | 4 (1.1) | 3 (1.1) | 3 (0.8) |
| Diagnosed sleep apnea |  |  |  |  |  |  |  |  |  |  |  |  |  |
| Yes | 89 (13.4) | 8 (18.2) | 81 (13.1) | 3 (10.0) | 86 (13.6) | 43 (14.6) | 46 (12.4) | 17 (8.5) | 72 (15.6) | 49 (16.7) | 39 (11.1) | 34 (12.6) | 55 (14.0) |
| No | 569 (85.7) | 36 (81.8) | 531 (85.9) | 26 (86.7) | 543 (85.6) | 248 (84.4) | 321 (86.8) | 182 (90.5) | 387 (83.6) | 242 (82.6) | 308 (87.7) | 233 (86.3) | 336 (85.3) |
| Missing | 6 (0.9) | 0 (0.0) | 6 (1.0) | 1 (3.3) | 5 (0.8) | 3 (1.0) | 3 (0.8) | 2 (1.0) | 4 (0.9) | 2 (0.7) | 4 (1.1) | 3 (1.1) | 3 (0.8) |
| Cumulative poor sleep score<sup>10</sup> |  |  |  |  |  |  |  |  |  |  |  |  |  |
| High | 96 (14.5) | 7 (15.9) | 89 (14.4) | 2 (6.7) | 94 (14.8) | 47 (16.0) | 49 (13.2) | 25 (12.4) | 71 (15.3) | 43 (14.7) | 51 (14.5) | 37 (13.7) | 59 (15.0) |
| Low | 565 (85.1) | 37 (84.1) | 526 (85.1) | 28 (93.3) | 537 (84.7) | 245 (83.3) | 320 (86.5) | 174 (86.6) | 391 (84.4) | 249 (85.0) | 298 (84.9) | 231 (85.6) | 334 (84.8) |
| Missing | 3 (0.5) | 0 (0.0) | 3 (0.5) | 0 (0.0) | 3 (0.5) | 2 (0.7) | 1 (0.3) | 2 (1.0) | 1 (0.2) | 1 (0.3) | 2 (0.6) | 2 (0.7) | 1 (0.3) |
| Latent class of multidimensional sleep<sup>11,12</sup> |  |  |  |  |  |  |  |  |  |  |  |  |  |
| Favorable sleep | 528 (79.25) | 35 (79.4) | 492 (79.4) | 27 (88.8) | 501 (78.8) | 227 (77.4) | 301 (80.8) | 156 (78.2) | 372 (79.7) | 233 (79.2) | 278 (79.0) | 212 (78.6) | 317 (79.7) |
| Poor sleep | 138 (20.75) | 9 (20.6) | 128 (20.6) | 3 (11.2) | 135 (21.2) | 66 (22.6) | 71 (19.2) | 44 (21.8) | 95 (20.3) | 61 (20.8) | 74 (21.0) | 58 (21.4) | 81 (20.3) |
| **Rural<sup>15</sup>** |  |  |  |  |  |  |  |  |  |  |  |  |  |
| **Characteristic** | **Total** | **Heating<sup>2</sup>** |  | **Cooling<sup>3</sup>** |  | **Moisture, mildew, or mold<sup>4</sup>** |  | **Renovations/repairs for anything other than moisture<sup>5</sup>** |  | **Pests<sup>6</sup>** |  | **Adverse housing conditions<sup>7</sup>** |  |
|  |  | **No** | **Yes** | **No** | **Yes** | **Yes** | **No** | **Yes** | **No** | **Yes** | **No** | **High** | **Low** |
| Total | 563 (18.5) | 51 (9.1) | 512 (90.9) | 27 (4.8) | 536 (95.2) | 248 (44.0) | 315 (56.0) | 175 (31.1) | 388 (68.9) | 198 (35.8) | 355 (64.2) | 219 (38.9) | 344 (61.1) |
| ***Sociodemographic characteristics*** |  |  |  |  |  |  |  |  |  |  |  |  |  |
| Age (years) | 57.2 ± 12 | 53.9 ±13.2 | 57.6 ±11.9 | 54 ±9.3 | 57.4 ±12.1 | 57.5 ±11.7 | 57 ±12.3 | 55.2 ±13 | 58.1 ±11.4 | 56.3 ±12.3 | 57.9 ±11.6 | 56.2 ±12.5 | 57.9 ±11.7 |
| Sex |  |  |  |  |  |  |  |  |  |  |  |  |  |
| Men | 155 (27.5) | 13 (25.5) | 142 (27.7) | 8 (29.6) | 147 (27.4) | 70 (28.2) | 85 (27.0) | 56 (32.0) | 99 (25.5) | 62 (31.3) | 90 (25.4) | 68 (31.1) | 87 (25.3) |
| Women | 406 (72.1) | 38 (74.5) | 368 (71.9) | 19 (70.4) | 387 (72.2) | 177 (71.4) | 229 (72.7) | 119 (68.0) | 287 (74.0) | 135 (68.2) | 264 (74.4) | 151 (68.9) | 255 (74.1) |
| Missing | 2 (0.4) | 0 (0.0) | 2 (0.4) | 0 (0.0) | 2 (0.4) | 1 (0.4) | 1 (0.3) | 0 (0.0) | 2 (0.5) | 1 (0.5) | 1 (0.3) | 0 (0.0) | 2 (0.6) |
| Race and ethnicity |  |  |  |  |  |  |  |  |  |  |  |  |  |
| Hispanic or Latino | 9 (1.6) | 0 (0.0) | 9 (1.8) | 0 (0.0) | 9 (1.7) | 4 (1.6) | 5 (1.6) | 5 (2.9) | 4 (1.0) | 5 (2.5) | 2 (0.6) | 5 (2.3) | 4 (1.2) |
| Non-Hispanic Black | 31 (5.5) | 3 (5.9) | 28 (5.5) | 0 (0.0) | 31 (5.8) | 14 (5.6) | 17 (5.4) | 7 (4.0) | 24 (6.2) | 12 (6.1) | 17 (4.8) | 11 (5.0) | 20 (5.8) |
| Non-Hispanic White | 492 (87.4) | 45 (88.2) | 447 (87.3) | 26 (96.3) | 466 (86.9) | 214 (86.3) | 278 (88.3) | 151 (86.3) | 341 (87.9) | 168 (84.8) | 318 (89.6) | 188 (85.8) | 304 (88.4) |
| Another race and ethnicity | 30 (5.3) | 3 (5.9) | 27 (5.3) | 1 (3.7) | 29 (5.4) | 16 (6.5) | 14 (4.4) | 12 (6.9) | 18 (4.6) | 12 (6.1) | 18 (5.1) | 15 (6.8) | 15 (4.4) |
| Missing | 1 (0.2) | 0 (0.0) | 1 (0.2) | 0 (0.0) | 1 (0.2) | 0 (0.0) | 1 (0.3) | 0 (0.0) | 1 (0.3) | 1 (0.5) | 0 (0.0) | 0 (0.0) | 1 (0.3) |
| Educational attainment |  |  |  |  |  |  |  |  |  |  |  |  |  |
| ≤ High School/GED | 49 (8.7) | 5 (9.8) | 44 (8.6) | 1 (3.7) | 48 (9.0) | 12 (4.8) | 37 (11.7) | 11 (6.3) | 38 (9.8) | 14 (7.1) | 34 (9.6) | 12 (5.5) | 37 (10.8) |
| Some college/technical or vocational degree | 168 (29.8) | 16 (31.4) | 152 (29.7) | 6 (22.2) | 162 (30.2) | 70 (28.2) | 98 (31.1) | 47 (26.9) | 121 (31.2) | 58 (29.3) | 108 (30.4) | 63 (28.8) | 105 (30.5) |
| ≥ Bachelor’s degree | 309 (54.9) | 29 (56.9) | 280 (54.7) | 20 (74.1) | 289 (53.9) | 145 (58.5) | 164 (52.1) | 98 (56.0) | 211 (54.4) | 111 (56.1) | 191 (53.8) | 125 (57.1) | 184 (53.5) |
| Missing | 37 (6.6) | 1 (2.0) | 36 (7.0) | 0 (0.0) | 37 (6.9) | 21 (8.5) | 16 (5.1) | 19 (10.9) | 18 (4.6) | 15 (7.6) | 22 (6.2) | 19 (8.7) | 18 (5.2) |
| Annual household income |  |  |  |  |  |  |  |  |  |  |  |  |  |
| <\$20,000 - \$49,999 | 161 (28.6) | 24 (47.1) | 137 (26.8) | 14 (51.9) | 147 (27.4) | 82 (33.1) | 79 (25.1) | 45 (25.7) | 116 (29.9) | 43 (21.7) | 115 (32.4) | 66 (30.1) | 95 (27.6) |
| \$50,0000 - \$79,999 | 162 (28.8) | 17 (33.3) | 145 (28.3) | 7 (25.9) | 155 (28.9) | 63 (25.4) | 99 (31.4) | 56 (32.0) | 106 (27.3) | 55 (27.8) | 102 (28.7) | 59 (26.9) | 103 (29.9) |
| ≥ \$80,000 | 197 (35.0) | 9 (17.6) | 188 (36.7) | 6 (22.2) | 191 (35.6) | 81 (32.7) | 116 (36.8) | 53 (30.3) | 144 (37.1) | 84 (42.4) | 111 (31.3) | 74 (33.8) | 123 (35.8) |
| Missing | 43 (7.6) | 1 (2.0) | 42 (8.2) | 0 (0.0) | 43 (8.0) | 22 (8.9) | 21 (6.7) | 21 (12.0) | 22 (5.7) | 16 (8.1) | 27 (7.6) | 20 (9.1) | 23 (6.7) |
| ***Residential characteristics*** |  |  |  |  |  |  |  |  |  |  |  |  |  |
| Type of current residence |  |  |  |  |  |  |  |  |  |  |  |  |  |
| Detached house | 483 (85.8) | 44 (86.3) | 439 (85.7) | 23 (85.2) | 460 (85.8) | 207 (83.5) | 276 (87.6) | 159 (90.9) | 324 (83.5) | 171 (86.4) | 305 (85.9) | 191 (87.2) | 292 (84.9) |
| Duplex/triplex or Row house/town house | 4 (0.7) | 2 (3.9) | 2 (0.4) | 0 (0.0) | 4 (0.7) | 3 (1.2) | 1 (0.3) | 1 (0.6) | 3 (0.8) | 3 (1.5) | 1 (0.3) | 3 (1.4) | 1 (0.3) |
| Apartment | 7 (1.2) | 1 (2.0) | 6 (1.2) | 0 (0.0) | 7 (1.3) | 7 (2.8) | 0 (0.0) | 3 (1.7) | 4 (1.0) | 3 (1.5) | 3 (0.8) | 5 (2.3) | 2 (0.6) |
| Mobile home / trailer | 43 (7.6) | 1 (2.0) | 42 (8.2) | 1 (3.7) | 42 (7.8) | 21 (8.5) | 22 (7.0) | 6 (3.4) | 37 (9.5) | 14 (7.1) | 28 (7.9) | 12 (5.5) | 31 (9.0) |
| Other type of residence | 25 (4.4) | 2 (3.9) | 23 (4.5) | 2 (7.4) | 23 (4.3) | 10 (4.0) | 15 (4.8) | 6 (3.4) | 19 (4.9) | 7 (3.5) | 17 (4.8) | 7 (3.2) | 18 (5.2) |
| Missing | 1 (0.2) | 1 (2.0) | 0 (0.0) | 1 (3.7) | 0 (0.0) | 0 (0.0) | 1 (0.3) | 0 (0.0) | 1 (0.3) | 0 (0.0) | 1 (0.3) | 1 (0.5) | 0 (0.0) |
| Duration of residency (months) | 202.1 ± 159 | 214.5 ± 205.9 | 200.9 ± 153.6 | 200.4 ± 163.7 | 202.2 ± 158.9 | 218.6 ± 165.2 | 189.2 ± 152.9 | 182.6 ± 160.7 | 211.1 ± 157.6 | 190.5 ± 153.1 | 210.2 ± 159.8 | 200.8 ± 163.3 | 203 ± 156.4 |
| ***Health behaviors and clinical characteristics*** |  |  |  |  |  |  |  |  |  |  |  |  |  |
| Current smoking |  |  |  |  |  |  |  |  |  |  |  |  |  |
| Yes | 45 (8.0) | 7 (13.7) | 38 (7.4) | 4 (14.8) | 41 (7.6) | 16 (6.5) | 29 (9.2) | 17 (9.7) | 28 (7.2) | 13 (6.6) | 29 (8.2) | 21 (9.6) | 24 (7.0) |
| No | 480 (85.3) | 43 (84.3) | 437 (85.4) | 23 (85.2) | 457 (85.3) | 210 (84.7) | 270 (85.7) | 137 (78.3) | 343 (88.4) | 169 (85.4) | 304 (85.6) | 176 (80.4) | 304 (88.4) |
| Missing | 38 (6.7) | 1 (2.0) | 37 (7.2) | 0 (0.0) | 38 (7.1) | 22 (8.9) | 16 (5.1) | 21 (12.0) | 17 (4.4) | 16 (8.1) | 22 (6.2) | 22 (10.0) | 16 (4.7) |
| Current alcohol use |  |  |  |  |  |  |  |  |  |  |  |  |  |
| Yes | 309 (54.9) | 29 (56.9) | 280 (54.7) | 19 (70.4) | 290 (54.1) | 137 (55.2) | 172 (54.6) | 102 (58.3) | 207 (53.4) | 112 (56.6) | 189 (53.2) | 125 (57.1) | 184 (53.5) |
| No | 181 (32.1) | 15 (29.4) | 166 (32.4) | 6 (22.2) | 175 (32.6) | 78 (31.5) | 103 (32.7) | 46 (26.3) | 135 (34.8) | 61 (30.8) | 118 (33.2) | 63 (28.8) | 118 (34.3) |
| Missing | 73 (13.0) | 7 (13.7) | 66 (12.9) | 2 (7.4) | 71 (13.2) | 33 (13.3) | 40 (12.7) | 27 (15.4) | 46 (11.9) | 25 (12.6) | 48 (13.5) | 31 (14.2) | 42 (12.2) |
| Body Mass Index (BMI, kg/m<sup>2</sup>) |  |  |  |  |  |  |  |  |  |  |  |  |  |
| Underweight (<18.5 kg/m<sup>2</sup>) | 6 (1.1) | 1 (2.0) | 5 (1.0) | 0 (0.0) | 6 (1.1) | 1 (0.4) | 5 (1.6) | 3 (1.7) | 3 (0.8) | 3 (1.5) | 3 (0.8) | 4 (1.8) | 2 (0.6) |
| Recommended weight (18.5 - < 25 kg/m<sup>2</sup>) | 139 (24.7) | 14 (27.5) | 125 (24.4) | 9 (33.3) | 130 (24.3) | 65 (26.2) | 74 (23.5) | 47 (26.9) | 92 (23.7) | 39 (19.7) | 97 (27.3) | 55 (25.1) | 84 (24.4) |
| Overweight (25 - < 30 kg/m<sup>2</sup>) | 176 (31.3) | 13 (25.5) | 163 (31.8) | 9 (33.3) | 167 (31.2) | 79 (31.9) | 97 (30.8) | 58 (33.1) | 118 (30.4) | 70 (35.4) | 102 (28.7) | 70 (32.0) | 106 (30.8) |
| Obesity (≥ 30 kg/m<sup>2</sup>) | 201 (35.7) | 20 (39.2) | 181 (35.4) | 8 (29.6) | 193 (36.0) | 78 (31.5) | 123 (39.0) | 48 (27.4) | 153 (39.4) | 70 (35.4) | 128 (36.1) | 67 (30.6) | 134 (39.0) |
| Missing | 41 (7.3) | 3 (5.9) | 38 (7.4) | 1 (3.7) | 40 (7.5) | 25 (10.1) | 16 (5.1) | 19 (10.9) | 22 (5.7) | 16 (8.1) | 25 (7.0) | 23 (10.5) | 18 (5.2) |
| Sleep medication use |  |  |  |  |  |  |  |  |  |  |  |  |  |
| Yes | 66 (11.7) | 3 (5.9) | 63 (12.3) | 4 (14.8) | 62 (11.6) | 24 (9.7) | 42 (13.3) | 23 (13.1) | 43 (11.1) | 31 (15.7) | 35 (9.9) | 23 (10.5) | 43 (12.5) |
| No | 490 (87.0) | 47 (92.2) | 443 (86.5) | 23 (85.2) | 467 (87.1) | 222 (89.5) | 268 (85.1) | 151 (86.3) | 339 (87.4) | 165 (83.3) | 315 (88.7) | 194 (88.6) | 296 (86.0) |
| Missing | 7 (1.2) | 1 (2.0) | 6 (1.2) | 0 (0.0) | 7 (1.3) | 2 (0.8) | 5 (1.6) | 1 (0.6) | 6 (1.5) | 2 (1.0) | 5 (1.4) | 2 (0.9) | 5 (1.5) |
| Physical activity<sup>9</sup> |  |  |  |  |  |  |  |  |  |  |  |  |  |
| Met physical activity guidelines | 70 (12.4) | 6 (11.8) | 64 (12.5) | 6 (22.2) | 64 (11.9) | 29 (11.7) | 41 (13.0) | 25 (14.3) | 45 (11.6) | 24 (12.1) | 45 (12.7) | 28 (12.8) | 42 (12.2) |
| Some physical activity | 437 (77.6) | 38 (74.5) | 399 (77.9) | 20 (74.1) | 417 (77.8) | 201 (81.0) | 236 (74.9) | 135 (77.1) | 302 (77.8) | 156 (78.8) | 273 (76.9) | 174 (79.5) | 263 (76.5) |
| No physical activity | 50 (8.9) | 4 (7.8) | 46 (9.0) | 1 (3.7) | 49 (9.1) | 15 (6.0) | 35 (11.1) | 12 (6.9) | 38 (9.8) | 17 (8.6) | 32 (9.0) | 15 (6.8) | 35 (10.2) |
| Missing | 6 (1.1) | 3 (5.9) | 3 (0.6) | 0 (0.0) | 6 (1.1) | 3 (1.2) | 3 (1.0) | 3 (1.7) | 3 (0.8) | 1 (0.5) | 5 (1.4) | 2 (0.9) | 4 (1.2) |
| ***Sleep health dimensions*** |  |  |  |  |  |  |  |  |  |  |  |  |  |
| Sleep duration |  |  |  |  |  |  |  |  |  |  |  |  |  |
| Short (< 7 hrs) | 207 (36.8) | 14 (27.5) | 193 (37.7) | 6 (22.2) | 201 (37.5) | 102 (41.1) | 105 (33.3) | 66 (37.7) | 141 (36.3) | 88 (44.4) | 114 (32.1) | 89 (40.6) | 118 (34.3) |
| Recommended (≥7 hrs) | 354 (62.9) | 37 (72.5) | 317 (61.9) | 21 (77.8) | 333 (62.1) | 145 (58.5) | 209 (66.3) | 108 (61.7) | 246 (63.4) | 110 (55.6) | 239 (67.3) | 130 (59.4) | 224 (65.1) |
| Missing | 2 (0.4) | 0 (0.0) | 2 (0.4) | 0 (0.0) | 2 (0.4) | 1 (0.4) | 1 (0.3) | 1 (0.6) | 1 (0.3) | 0 (0.0) | 2 (0.6) | 0 (0.0) | 2 (0.6) |
| Long sleep onset latency |  |  |  |  |  |  |  |  |  |  |  |  |  |
| Yes | 171 (30.4) | 16 (31.4) | 155 (30.3) | 8 (29.6) | 163 (30.4) | 76 (30.6) | 95 (30.2) | 56 (32.0) | 115 (29.6) | 60 (30.3) | 106 (29.9) | 67 (30.6) | 104 (30.2) |
| No | 391 (69.4) | 35 (68.6) | 356 (69.5) | 19 (70.4) | 372 (69.4) | 171 (69.0) | 220 (69.8) | 119 (68.0) | 272 (70.1) | 138 (69.7) | 248 (69.9) | 152 (69.4) | 239 (69.5) |
| Missing | 1 (0.2) | 0 (0.0) | 1 (0.2) | 0 (0.0) | 1 (0.2) | 1 (0.4) | 0 (0.0) | 0 (0.0) | 1 (0.3) | 0 (0.0) | 1 (0.3) | 0 (0.0) | 1 (0.3) |
| Sleep maintenance difficulty |  |  |  |  |  |  |  |  |  |  |  |  |  |
| Yes | 182 (32.3) | 16 (31.4) | 166 (32.4) | 8 (29.6) | 174 (32.5) | 90 (36.3) | 92 (29.2) | 61 (34.9) | 121 (31.2) | 63 (31.8) | 114 (32.1) | 75 (34.2) | 107 (31.1) |
| No | 371 (65.9) | 33 (64.7) | 338 (66.0) | 18 (66.7) | 353 (65.9) | 151 (60.9) | 220 (69.8) | 112 (64.0) | 259 (66.8) | 134 (67.7) | 232 (65.4) | 140 (63.9) | 231 (67.2) |
| Missing | 10 (1.8) | 2 (3.9) | 8 (1.6) | 1 (3.7) | 9 (1.7) | 7 (2.8) | 3 (1.0) | 2 (1.1) | 8 (2.1) | 1 (0.5) | 9 (2.5) | 4 (1.8) | 6 (1.7) |
| Daytime dysfunction |  |  |  |  |  |  |  |  |  |  |  |  |  |
| Yes | 8 (1.4) | 0 (0.0) | 8 (1.6) | 0 (0.0) | 8 (1.5) | 6 (2.4) | 2 (0.6) | 3 (1.7) | 5 (1.3) | 4 (2.0) | 4 (1.1) | 4 (1.8) | 4 (1.2) |
| No | 547 (97.2) | 50 (98.0) | 497 (97.1) | 27 (100.0) | 520 (97.0) | 238 (96.0) | 309 (98.1) | 172 (98.3) | 375 (96.6) | 194 (98.0) | 343 (96.6) | 215 (98.2) | 332 (96.5) |
| Missing | 8 (1.4) | 1 (2.0) | 7 (1.4) | 0 (0.0) | 8 (1.5) | 4 (1.6) | 4 (1.3) | 0 (0.0) | 8 (2.1) | 0 (0.0) | 8 (2.3) | 0 (0.0) | 8 (2.3) |
| Diagnosed insomnia |  |  |  |  |  |  |  |  |  |  |  |  |  |
| Yes | 20 (3.6) | 0 (0.0) | 20 (3.9) | 0 (0.0) | 20 (3.7) | 7 (2.8) | 13 (4.1) | 7 (4.0) | 13 (3.4) | 11 (5.6) | 9 (2.5) | 8 (3.7) | 12 (3.5) |
| No | 542 (96.3) | 51 (100.0) | 491 (95.9) | 27 (100.0) | 515 (96.1) | 240 (96.8) | 302 (95.9) | 168 (96.0) | 374 (96.4) | 187 (94.4) | 345 (97.2) | 211 (96.3) | 331 (96.2) |
| Missing | 1 (0.2) | 0 (0.0) | 1 (0.2) | 0 (0.0) | 1 (0.2) | 1 (0.4) | 0 (0.0) | 0 (0.0) | 1 (0.3) | 0 (0.0) | 1 (0.3) | 0 (0.0) | 1 (0.3) |
| Diagnosed sleep apnea |  |  |  |  |  |  |  |  |  |  |  |  |  |
| Yes | 77 (13.7) | 8 (15.7) | 69 (13.5) | 4 (14.8) | 73 (13.6) | 32 (12.9) | 45 (14.3) | 25 (14.3) | 52 (13.4) | 31 (15.7) | 45 (12.7) | 30 (13.7) | 47 (13.7) |
| No | 485 (86.1) | 43 (84.3) | 442 (86.3) | 23 (85.2) | 462 (86.2) | 215 (86.7) | 270 (85.7) | 150 (85.7) | 335 (86.3) | 167 (84.3) | 309 (87.0) | 189 (86.3) | 296 (86.0) |
| Missing | 1 (0.2) | 0 (0.0) | 1 (0.2) | 0 (0.0) | 1 (0.2) | 1 (0.4) | 0 (0.0) | 0 (0.0) | 1 (0.3) | 0 (0.0) | 1 (0.3) | 0 (0.0) | 1 (0.3) |
| Cumulative poor sleep score<sup>10</sup> |  |  |  |  |  |  |  |  |  |  |  |  |  |
| High | 84 (14.9) | 7 (13.7) | 77 (15.0) | 3 (11.1) | 81 (15.1) | 40 (16.1) | 44 (14.0) | 32 (18.3) | 52 (13.4) | 37 (18.7) | 44 (12.4) | 39 (17.8) | 45 (13.1) |
| Low | 478 (84.9) | 44 (86.3) | 434 (84.8) | 24 (88.9) | 454 (84.7) | 207 (83.5) | 271 (86.0) | 143 (81.7) | 335 (86.3) | 161 (81.3) | 310 (87.3) | 180 (82.2) | 298 (86.6) |
| Missing | 1 (0.2) | 0 (0.0) | 1 (0.2) | 0 (0.0) | 1 (0.2) | 1 (0.4) | 0 (0.0) | 0 (0.0) | 1 (0.3) | 0 (0.0) | 1 (0.3) | 0 (0.0) | 1 (0.3) |
| Latent class of multidimensional sleep<sup>11,12</sup> |  |  |  |  |  |  |  |  |  |  |  |  |  |
| Favorable sleep | 441 (77.84) | 43 (84.2) | 397 (77.2) | 23 (84.6) | 418 (77.5) | 193 (77.7) | 248 (78.0) | 135 (76.9) | 306 (78.2) | 150 (75.6) | 283 (79.3) | 170 (77.1) | 271 (78.3) |
| Poor sleep | 125 (22.16) | 8 (15.8) | 117 (22.8) | 4 (15.4) | 121 (22.5) | 55 (22.3) | 70 (22.0) | 41 (23.1) | 85 (21.8) | 49 (24.4) | 74 (20.7) | 50 (22.9) | 75 (21.7) |
| **Other residence location<sup>16</sup>** |  |  |  |  |  |  |  |  |  |  |  |  |  |
| **Characteristic** | **Total** | **Heating<sup>2</sup>** |  | **Cooling<sup>3</sup>** |  | **Moisture, mildew, or mold<sup>4</sup>** |  | **Renovations/repairs for anything other than moisture<sup>5</sup>** |  | **Pests<sup>6</sup>** |  | **Adverse housing conditions<sup>7</sup>** |  |
|  |  | **No** | **Yes** | **No** | **Yes** | **Yes** | **No** | **Yes** | **No** | **Yes** | **No** | **High** | **Low** |
| Total | 35 (1.2) | 3 (8.6) | 32 (91.4) | 3 (8.6) | 32 (91.4) | 15 (42.9) | 20 (57.1) | 6 (17.1) | 29 (82.9) | 15 (44.1) | 19 (55.9) | 11 (31.4) | 24 (68.6) |
| ***Sociodemographic characteristics*** |  |  |  |  |  |  |  |  |  |  |  |  |  |
| Age (years) | 58.1 ± 15.3 | 35.4 ± 10.1 | 60.2 ± 14 | 43.8 ± 13 | 59.4 ± 15 | 61.4 ± 15.8 | 55.5 ± 14.9 | 56.5 ± 20.5 | 58.4 ± 14.5 | 55.7 ± 13 | 60.4 ± 17.2 | 57.9 ± 19.4 | 58.1 ± 13.5 |
| Sex |  |  |  |  |  |  |  |  |  |  |  |  |  |
| Men | 6 (17.1) | 1 (33.3) | 5 (15.6) | 1 (33.3) | 5 (15.6) | 2 (13.3) | 4 (20.0) | 1 (16.7) | 5 (17.2) | 1 (6.7) | 5 (26.3) | 1 (9.1) | 5 (20.8) |
| Women | 29 (82.9) | 2 (66.7) | 27 (84.4) | 2 (66.7) | 27 (84.4) | 13 (86.7) | 16 (80.0) | 5 (83.3) | 24 (82.8) | 14 (93.3) | 14 (73.7) | 10 (90.9) | 19 (79.2) |
| Missing | 0 (0.0) | 0 (0.0) | 0 (0.0) | 0 (0.0) | 0 (0.0) | 0 (0.0) | 0 (0.0) | 0 (0.0) | 0 (0.0) | 0 (0.0) | 0 (0.0) | 0 (0.0) | 0 (0.0) |
| Race and ethnicity |  |  |  |  |  |  |  |  |  |  |  |  |  |
| Hispanic or Latino | 1 (2.9) | 0 (0.0) | 1 (3.1) | 0 (0.0) | 1 (3.1) | 0 (0.0) | 1 (5.0) | 0 (0.0) | 1 (3.4) | 0 (0.0) | 1 (5.3) | 0 (0.0) | 1 (4.2) |
| Non-Hispanic Black | 4 (11.4) | 0 (0.0) | 4 (12.5) | 0 (0.0) | 4 (12.5) | 0 (0.0) | 4 (20.0) | 0 (0.0) | 4 (13.8) | 2 (13.3) | 2 (10.5) | 0 (0.0) | 4 (16.7) |
| Non-Hispanic White | 29 (82.9) | 3 (100.0) | 26 (81.3) | 3 (100.0) | 26 (81.3) | 15 (100.0) | 14 (70.0) | 5 (83.3) | 24 (82.8) | 13 (86.7) | 15 (78.9) | 11 (100.0) | 18 (75.0) |
| Another race and ethnicity | 1 (2.9) | 0 (0.0) | 1 (3.1) | 0 (0.0) | 1 (3.1) | 0 (0.0) | 1 (5.0) | 1 (16.7) | 0 (0.0) | 0 (0.0) | 1 (5.3) | 0 (0.0) | 1 (4.2) |
| Missing | 0 (0.0) | 0 (0.0) | 0 (0.0) | 0 (0.0) | 0 (0.0) | 0 (0.0) | 0 (0.0) | 0 (0.0) | 0 (0.0) | 0 (0.0) | 0 (0.0) | 0 (0.0) | 0 (0.0) |
| Educational attainment |  |  |  |  |  |  |  |  |  |  |  |  |  |
| ≤ High School/GED | 3 (8.6) | 0 (0.0) | 3 (9.4) | 0 (0.0) | 3 (9.4) | 0 (0.0) | 3 (15.0) | 0 (0.0) | 3 (10.3) | 1 (6.7) | 2 (10.5) | 0 (0.0) | 3 (12.5) |
| Some college/technical or vocational degree | 9 (25.7) | 0 (0.0) | 9 (28.1) | 0 (0.0) | 9 (28.1) | 2 (13.3) | 7 (35.0) | 0 (0.0) | 9 (31.0) | 4 (26.7) | 5 (26.3) | 1 (9.1) | 8 (33.3) |
| ≥ Bachelor’s degree | 21 (60.0) | 2 (66.7) | 19 (59.4) | 3 (100.0) | 18 (56.3) | 12 (80.0) | 9 (45.0) | 4 (66.7) | 17 (58.6) | 9 (60.0) | 11 (57.9) | 8 (72.7) | 13 (54.2) |
| Missing | 2 (5.7) | 1 (33.3) | 1 (3.1) | 0 (0.0) | 2 (6.3) | 1 (6.7) | 1 (5.0) | 2 (33.3) | 0 (0.0) | 1 (6.7) | 1 (5.3) | 2 (18.2) | 0 (0.0) |
| Annual household income |  |  |  |  |  |  |  |  |  |  |  |  |  |
| <\$20,000 - \$49,999 | 17 (48.6) | 1 (33.3) | 16 (50.0) | 2 (66.7) | 15 (46.9) | 8 (53.3) | 9 (45.0) | 1 (16.7) | 16 (55.2) | 8 (53.3) | 8 (42.1) | 5 (45.5) | 12 (50.0) |
| \$50,0000 - \$79,999 | 3 (8.6) | 1 (33.3) | 2 (6.3) | 1 (33.3) | 2 (6.3) | 1 (6.7) | 2 (10.0) | 0 (0.0) | 3 (10.3) | 2 (13.3) | 1 (5.3) | 1 (9.1) | 2 (8.3) |
| ≥ \$80,000 | 12 (34.3) | 0 (0.0) | 12 (37.5) | 0 (0.0) | 12 (37.5) | 5 (33.3) | 7 (35.0) | 3 (50.0) | 9 (31.0) | 4 (26.7) | 8 (42.1) | 3 (27.3) | 9 (37.5) |
| Missing | 3 (8.6) | 1 (33.3) | 2 (6.3) | 0 (0.0) | 3 (9.4) | 1 (6.7) | 2 (10.0) | 2 (33.3) | 1 (3.4) | 1 (6.7) | 2 (10.5) | 2 (18.2) | 1 (4.2) |
| ***Residential characteristics*** |  |  |  |  |  |  |  |  |  |  |  |  |  |
| Type of current residence |  |  |  |  |  |  |  |  |  |  |  |  |  |
| Detached house | 23 (65.7) | 2 (66.7) | 21 (65.6) | 1 (33.3) | 22 (68.8) | 10 (66.7) | 13 (65.0) | 3 (50.0) | 20 (69.0) | 9 (60.0) | 14 (73.7) | 7 (63.6) | 16 (66.7) |
| Duplex/triplex or Row house/town house | 3 (8.6) | 0 (0.0) | 3 (9.4) | 1 (33.3) | 2 (6.3) | 2 (13.3) | 1 (5.0) | 1 (16.7) | 2 (6.9) | 3 (20.0) | 0 (0.0) | 2 (18.2) | 1 (4.2) |
| Apartment | 3 (8.6) | 1 (33.3) | 2 (6.3) | 1 (33.3) | 2 (6.3) | 1 (6.7) | 2 (10.0) | 0 (0.0) | 3 (10.3) | 2 (13.3) | 1 (5.3) | 1 (9.1) | 2 (8.3) |
| Mobile home / trailer | 0 (0.0) | 0 (0.0) | 0 (0.0) | 0 (0.0) | 0 (0.0) | 0 (0.0) | 0 (0.0) | 0 (0.0) | 0 (0.0) | 0 (0.0) | 0 (0.0) | 0 (0.0) | 0 (0.0) |
| Other type of residence | 6 (17.1) | 0 (0.0) | 6 (18.8) | 0 (0.0) | 6 (18.8) | 2 (13.3) | 4 (20.0) | 2 (33.3) | 4 (13.8) | 1 (6.7) | 4 (21.1) | 1 (9.1) | 5 (20.8) |
| Missing | 0 (0.0) | 0 (0.0) | 0 (0.0) | 0 (0.0) | 0 (0.0) | 0 (0.0) | 0 (0.0) | 0 (0.0) | 0 (0.0) | 0 (0.0) | 0 (0.0) | 0 (0.0) | 0 (0.0) |
| Duration of residency (months) | 168.6 ± 159.8 | 47.7 ± 214.8 | 179.9 ± 162.6 | 57 ± 11.3 | 179 ± 163.3 | 197.8 ± 174.9 | 146.7 ± 148.2 | 106.2 ± 84.3 | 181.5 ± 169.5 | 162.3 ± 150.1 | 181.8 ± 170.6 | 177.4 ± 163.1 | 164.5 ± 161.6 |
| ***Health behaviors and clinical characteristics*** |  |  |  |  |  |  |  |  |  |  |  |  |  |
| Current smoking |  |  |  |  |  |  |  |  |  |  |  |  |  |
| Yes | 3 (8.6) | 1 (33.3) | 2 (6.3) | 1 (33.3) | 2 (6.3) | 2 (13.3) | 1 (5.0) | 0 (0.0) | 3 (10.3) | 1 (6.7) | 2 (10.5) | 1 (9.1) | 2 (8.3) |
| No | 30 (85.7) | 1 (33.3) | 29 (90.6) | 2 (66.7) | 28 (87.5) | 12 (80.0) | 18 (90.0) | 4 (66.7) | 26 (89.7) | 13 (86.7) | 16 (84.2) | 8 (72.7) | 22 (91.7) |
| Missing | 2 (5.7) | 1 (33.3) | 1 (3.1) | 0 (0.0) | 2 (6.3) | 1 (6.7) | 1 (5.0) | 2 (33.3) | 0 (0.0) | 1 (6.7) | 1 (5.3) | 2 (18.2) | 0 (0.0) |
| Current alcohol use |  |  |  |  |  |  |  |  |  |  |  |  |  |
| Yes | 19 (54.3) | 2 (66.7) | 17 (53.1) | 2 (66.7) | 17 (53.1) | 9 (60.0) | 10 (50.0) | 2 (33.3) | 17 (58.6) | 8 (53.3) | 11 (57.9) | 6 (54.5) | 13 (54.2) |
| No | 12 (34.3) | 0 (0.0) | 12 (37.5) | 1 (33.3) | 11 (34.4) | 4 (26.7) | 8 (40.0) | 2 (33.3) | 10 (34.5) | 5 (33.3) | 7 (36.8) | 3 (27.3) | 9 (37.5) |
| Missing | 4 (11.4) | 1 (33.3) | 3 (9.4) | 0 (0.0) | 4 (12.5) | 2 (13.3) | 2 (10.0) | 2 (33.3) | 2 (6.9) | 2 (13.3) | 1 (5.3) | 2 (18.2) | 2 (8.3) |
| Body Mass Index (BMI, kg/m<sup>2</sup>) |  |  |  |  |  |  |  |  |  |  |  |  |  |
| Underweight (<18.5 kg/m<sup>2</sup>) | 1 (2.9) | 0 (0.0) | 1 (3.1) | 0 (0.0) | 1 (3.1) | 0 (0.0) | 1 (5.0) | 0 (0.0) | 1 (3.4) | 1 (6.7) | 0 (0.0) | 0 (0.0) | 1 (4.2) |
| Recommended weight (18.5 - < 25 kg/m<sup>2</sup>) | 12 (34.3) | 0 (0.0) | 12 (37.5) | 0 (0.0) | 12 (37.5) | 6 (40.0) | 6 (30.0) | 1 (16.7) | 11 (37.9) | 3 (20.0) | 9 (47.4) | 3 (27.3) | 9 (37.5) |
| Overweight (25 - < 30 kg/m<sup>2</sup>) | 5 (14.3) | 0 (0.0) | 5 (15.6) | 0 (0.0) | 5 (15.6) | 1 (6.7) | 4 (20.0) | 2 (33.3) | 3 (10.3) | 1 (6.7) | 4 (21.1) | 1 (9.1) | 4 (16.7) |
| Obesity (≥ 30 kg/m<sup>2</sup>) | 13 (37.1) | 1 (33.3) | 12 (37.5) | 2 (66.7) | 11 (34.4) | 5 (33.3) | 8 (40.0) | 1 (16.7) | 12 (41.4) | 8 (53.3) | 4 (21.1) | 3 (27.3) | 10 (41.7) |
| Missing | 4 (11.4) | 2 (66.7) | 2 (6.3) | 1 (33.3) | 3 (9.4) | 3 (20.0) | 1 (5.0) | 2 (33.3) | 2 (6.9) | 2 (13.3) | 2 (10.5) | 4 (36.4) | 0 (0.0) |
| Sleep medication use |  |  |  |  |  |  |  |  |  |  |  |  |  |
| Yes | 3 (8.6) | 0 (0.0) | 3 (9.4) | 0 (0.0) | 3 (9.4) | 1 (6.7) | 2 (10.0) | 1 (16.7) | 2 (6.9) | 1 (6.7) | 2 (10.5) | 1 (9.1) | 2 (8.3) |
| No | 31 (88.6) | 3 (100.0) | 28 (87.5) | 3 (100.0) | 28 (87.5) | 14 (93.3) | 17 (85.0) | 5 (83.3) | 26 (89.7) | 14 (93.3) | 16 (84.2) | 10 (90.9) | 21 (87.5) |
| Missing | 1 (2.9) | 0 (0.0) | 1 (3.1) | 0 (0.0) | 1 (3.1) | 0 (0.0) | 1 (5.0) | 0 (0.0) | 1 (3.4) | 0 (0.0) | 1 (5.3) | 0 (0.0) | 1 (4.2) |
| Physical activity<sup>9</sup> |  |  |  |  |  |  |  |  |  |  |  |  |  |
| Met physical activity guidelines | 1 (2.9) | 0 (0.0) | 1 (3.1) | 0 (0.0) | 1 (3.1) | 1 (6.7) | 0 (0.0) | 0 (0.0) | 1 (3.4) | 0 (0.0) | 0 (0.0) | 0 (0.0) | 1 (4.2) |
| Some physical activity | 32 (91.4) | 3 (100.0) | 29 (90.6) | 3 (100.0) | 29 (90.6) | 14 (93.3) | 18 (90.0) | 6 (100.0) | 26 (89.7) | 15 (100.0) | 17 (89.5) | 11 (100.0) | 21 (87.5) |
| No physical activity | 2 (5.7) | 0 (0.0) | 2 (6.3) | 0 (0.0) | 2 (6.3) | 0 (0.0) | 2 (10.0) | 0 (0.0) | 2 (6.9) | 0 (0.0) | 2 (10.5) | 0 (0.0) | 2 (8.3) |
| Missing | 0 (0.0) | 0 (0.0) | 0 (0.0) | 0 (0.0) | 0 (0.0) | 0 (0.0) | 0 (0.0) | 0 (0.0) | 0 (0.0) | 0 (0.0) | 0 (0.0) | 0 (0.0) | 0 (0.0) |
| ***Sleep health dimensions*** |  |  |  |  |  |  |  |  |  |  |  |  |  |
| Sleep duration |  |  |  |  |  |  |  |  |  |  |  |  |  |
| Short (< 7 hrs) | 11 (31.4) | 0 (0.0) | 11 (34.4) | 0 (0.0) | 11 (34.4) | 5 (33.3) | 6 (30.0) | 1 (16.7) | 10 (34.5) | 4 (26.7) | 6 (31.6) | 1 (9.1) | 10 (41.7) |
| Recommended (≥7 hrs) | 24 (68.6) | 3 (100.0) | 21 (65.6) | 3 (100.0) | 21 (65.6) | 10 (66.7) | 14 (70.0) | 5 (83.3) | 19 (65.5) | 11 (73.3) | 13 (68.4) | 10 (90.9) | 14 (58.3) |
| Missing | 0 (0.0) | 0 (0.0) | 0 (0.0) | 0 (0.0) | 0 (0.0) | 0 (0.0) | 0 (0.0) | 0 (0.0) | 0 (0.0) | 0 (0.0) | 0 (0.0) | 0 (0.0) | 0 (0.0) |
| Long sleep onset latency |  |  |  |  |  |  |  |  |  |  |  |  |  |
| Yes | 5 (14.3) | 0 (0.0) | 5 (15.6) | 0 (0.0) | 5 (15.6) | 2 (13.3) | 3 (15.0) | 1 (16.7) | 4 (13.8) | 4 (26.7) | 1 (5.3) | 2 (18.2) | 3 (12.5) |
| No | 30 (85.7) | 3 (100.0) | 27 (84.4) | 3 (100.0) | 27 (84.4) | 13 (86.7) | 17 (85.0) | 5 (83.3) | 25 (86.2) | 11 (73.3) | 18 (94.7) | 9 (81.8) | 21 (87.5) |
| Missing | 0 (0.0) | 0 (0.0) | 0 (0.0) | 0 (0.0) | 0 (0.0) | 0 (0.0) | 0 (0.0) | 0 (0.0) | 0 (0.0) | 0 (0.0) | 0 (0.0) | 0 (0.0) | 0 (0.0) |
| Sleep maintenance difficulty |  |  |  |  |  |  |  |  |  |  |  |  |  |
| Yes | 10 (28.6) | 0 (0.0) | 10 (31.3) | 0 (0.0) | 10 (31.3) | 5 (33.3) | 5 (25.0) | 2 (33.3) | 8 (27.6) | 5 (33.3) | 4 (21.1) | 3 (27.3) | 7 (29.2) |
| No | 24 (68.6) | 3 (100.0) | 21 (65.6) | 3 (100.0) | 21 (65.6) | 10 (66.7) | 14 (70.0) | 4 (66.7) | 20 (69.0) | 10 (66.7) | 14 (73.7) | 8 (72.7) | 16 (66.7) |
| Missing | 1 (2.9) | 0 (0.0) | 1 (3.1) | 0 (0.0) | 1 (3.1) | 0 (0.0) | 1 (5.0) | 0 (0.0) | 1 (3.4) | 0 (0.0) | 1 (5.3) | 0 (0.0) | 1 (4.2) |
| Daytime dysfunction |  |  |  |  |  |  |  |  |  |  |  |  |  |
| Yes | 2 (5.7) | 0 (0.0) | 2 (6.3) | 0 (0.0) | 2 (6.3) | 2 (13.3) | 0 (0.0) | 1 (16.7) | 1 (3.4) | 1 (6.7) | 0 (0.0) | 1 (9.1) | 1 (4.2) |
| No | 33 (94.3) | 3 (100.0) | 30 (93.8) | 3 (100.0) | 30 (93.8) | 13 (86.7) | 20 (100.0) | 5 (83.3) | 28 (96.6) | 14 (93.3) | 19 (100.0) | 10 (90.9) | 23 (95.8) |
| Missing | 0 (0.0) | 0 (0.0) | 0 (0.0) | 0 (0.0) | 0 (0.0) | 0 (0.0) | 0 (0.0) | 0 (0.0) | 0 (0.0) | 0 (0.0) | 0 (0.0) | 0 (0.0) | 0 (0.0) |
| Diagnosed insomnia |  |  |  |  |  |  |  |  |  |  |  |  |  |
| Yes | 1 (2.9) | 0 (0.0) | 1 (3.1) | 0 (0.0) | 1 (3.1) | 1 (6.7) | 0 (0.0) | 1 (16.7) | 0 (0.0) | 1 (6.7) | 0 (0.0) | 1 (9.1) | 0 (0.0) |
| No | 34 (97.1) | 3 (100.0) | 31 (96.9) | 3 (100.0) | 31 (96.9) | 14 (93.3) | 20 (100.0) | 5 (83.3) | 29 (100.0) | 14 (93.3) | 19 (100.0) | 10 (90.9) | 24 (100.0) |
| Missing | 0 (0.0) | 0 (0.0) | 0 (0.0) | 0 (0.0) | 0 (0.0) | 0 (0.0) | 0 (0.0) | 0 (0.0) | 0 (0.0) | 0 (0.0) | 0 (0.0) | 0 (0.0) | 0 (0.0) |
| Diagnosed sleep apnea |  |  |  |  |  |  |  |  |  |  |  |  |  |
| Yes | 5 (14.3) | 0 (0.0) | 5 (15.6) | 0 (0.0) | 5 (15.6) | 1 (6.7) | 4 (20.0) | 1 (16.7) | 4 (13.8) | 1 (6.7) | 3 (15.8) | 0 (0.0) | 5 (20.8) |
| No | 30 (85.7) | 3 (100.0) | 27 (84.4) | 3 (100.0) | 27 (84.4) | 14 (93.3) | 16 (80.0) | 5 (83.3) | 25 (86.2) | 14 (93.3) | 16 (84.2) | 11 (100.0) | 19 (79.2) |
| Missing | 0 (0.0) | 0 (0.0) | 0 (0.0) | 0 (0.0) | 0 (0.0) | 0 (0.0) | 0 (0.0) | 0 (0.0) | 0 (0.0) | 0 (0.0) | 0 (0.0) | 0 (0.0) | 0 (0.0) |
| Cumulative poor sleep score<sup>10</sup> |  |  |  |  |  |  |  |  |  |  |  |  |  |
| High | 3 (8.6) | 0 (0.0) | 3 (9.4) | 0 (0.0) | 3 (9.4) | 2 (13.3) | 1 (5.0) | 1 (16.7) | 2 (6.9) | 2 (13.3) | 0 (0.0) | 1 (9.1) | 2 (8.3) |
| Low | 32 (91.4) | 3 (100.0) | 29 (90.6) | 3 (100.0) | 29 (90.6) | 13 (86.7) | 19 (95.0) | 5 (83.3) | 27 (93.1) | 13 (86.7) | 19 (100.0) | 10 (90.9) | 22 (91.7) |
| Missing | 0 (0.0) | 0 (0.0) | 0 (0.0) | 0 (0.0) | 0 (0.0) | 0 (0.0) | 0 (0.0) | 0 (0.0) | 0 (0.0) | 0 (0.0) | 0 (0.0) | 0 (0.0) | 0 (0.0) |
| Latent class of multidimensional sleep<sup>11,12</sup> |  |  |  |  |  |  |  |  |  |  |  |  |  |
| Favorable sleep | 34 (86.95) | 3 (87.8) | 31 (87.1) | 3 (98.8) | 31 (86.0) | 15 (81.7) | 19 (91.9) | 5 (84.4) | 29 (87.4) | 14 (83.1) | 20 (99.5) | 11 (82.7) | 23 (89.3) |
| Poor sleep | 5 (13.05) | 1 (22.3) | 5 (12.9) | 0 (0.0) | 5 (14.0) | 3 (18.3) | 2 (8.1) | 1 (15.6) | 4 (12.6) | 3 (16.9) | 1 (4.9) | 2 (17.3) | 3 (10.7) |

Data are presented as mean ± standard deviation or n (%).
<sup>1</sup>Missingurbanicity/rurality: n = 33
<sup>2</sup>Absence of a central heating system was assessed by asking participants, 'Does your current residence have a central heating system with ducts that blow air into most rooms?'. Participants responded 'yes' or 'no'.
<sup>3</sup>Absence of a cooling system was assessed by asking participants, 'Do you use air conditioning to cool your current residence?'. Participants responded 'yes' or 'no'.
<sup>4</sup>Moisture, mildew, or mold was assessed by asking participants four questions regarding dampness, mildew odor or musty smell, renovations/repairs due to moisture damage, and presence of mold: '(1) During the past 12 months, has there been water or dampness in your residence from broken pipes, leaks, heavy rain, or floods', dichotomized as 'yes' or 'no'; (2) 'How many weeks in the last 52 weeks (1 year) has your residence had a mildew odor or musty smell', dichotomized as 'yes' for ≥1 week and 'no' for 0 weeks; (3) 'During the time you have lived there, have there been renovations or repairs (due to moisture damage) in your residence?', dichotomized as 'yes' or 'no'; and (4) 'How many weeks in the last 52 weeks (1 year) have you noticed mold in our residence dichotomized as 'yes' for ≥ 1 week and 'no' for 0 weeks. The responses to the prior four questions to capture moisture, mildew, or mold were combined and dichotomized as ‘yes’ if participants responded ‘yes’ or ‘1 or more weeks’ to any of the questions versus ‘no’ if participants responded ‘no’ or ‘0 weeks’ to all the questions. Further, if participants left ≤3 responses blank but reported ‘no’ to at least one question about moisture, mildew, or mold (~4% of observations), response was categorized as ‘no’. If participants did not respond to any of the four questions, moisture, mildew, or mold was coded as missing..
<sup>5</sup>Renovations/repairs for anything other than moisture was assessed by asking participants, 'Other than for moisture damage, has there been painting, wall-papering, or floor refinishing in your current residence during the past 12 months?'. Participants responded 'yes' or 'no'.
<sup>6</sup>Pests was assessed by asking participants, 'During the time you have been living in your current residence, has your residence ever been treated regularly with insecticides or pesticides, either by you or someone else?'. Participants responded 'yes' or 'no'.
<sup>7</sup>Adverse housing conditions is a cumulative measure of all adverse physical housing conditions. This was defined as 'High' if participants reported ≥ 2 housing exposures and 'Low' if participants reported < 2 housing exposures.
<sup>8</sup>Missing housing conditions among urban: 'Pests' (n = 44)
<sup>9</sup>Individuals reported physical activity responding to three questions: (1) 'Times per week on average spent exercising more than 15 minutes - mild exercise', (2) 'Times per week on average spent exercising more than 15 minutes - moderate exercise', and (3) 'Times per week on average spend exercising more than 15 minutes - strenuous exercise'. Physical activity was defined as 'Met physical activity requirements' if participants reported any combination of having 75 minutes of strenuous exercise or 150 minutes of moderate exercise, 'Some physical activity' if participants reported any amount of exercise less than 75 minutes of strenuous exercise or 150 minutes of moderate exercise, and 'No physical activity' if participants reported 0 times per week for mild, moderate, and strenuous exercise.
<sup>10</sup>Cumulative poor sleep score was derived by allotting one point per sleep dimension. High poor sleep score was defined as having a score of ≥ 3 sleep health dimensions. Low poor sleep score was defined as having a score of < 3 sleep health dimensions.
<sup>11</sup>The sum counts may not match the total N because pooled estimates are based on averaged class proportions across imputations. Pooled results reflect averaged proportions rather than raw counts.
<sup>12</sup>Multiple imputation was applied only to the covariates in the latent class model. Since latent class indicators were not imputed, individuals missing all latent class indicators could not be assigned a posterior class probability and as such, were excluded from the latent class frequency counts.
<sup>13</sup>Missing housing conditions among suburban: ‘Heating’: (n = 3); 'Pests' (n = 50)
<sup>14</sup>Missing housing conditions among small town: ‘Heating’: (n = 2); 'Pests' (n = 20)
<sup>15</sup>Missing housing conditions among rural: 'Pests' (n = 10)
<sup>16</sup>Missing housing conditions among other: ‘Pests' (n = 1)

**Supplemental Table 10.**
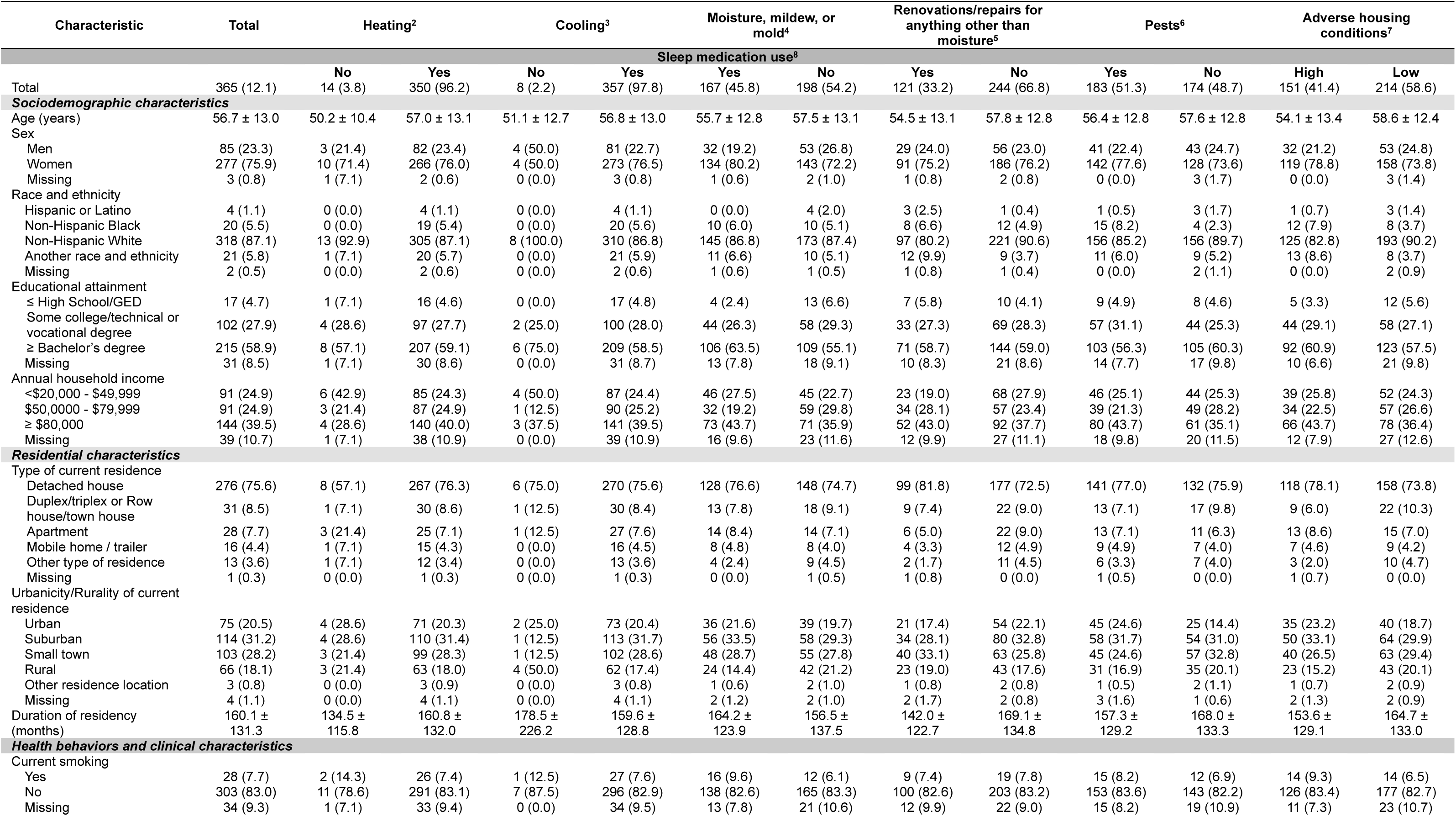
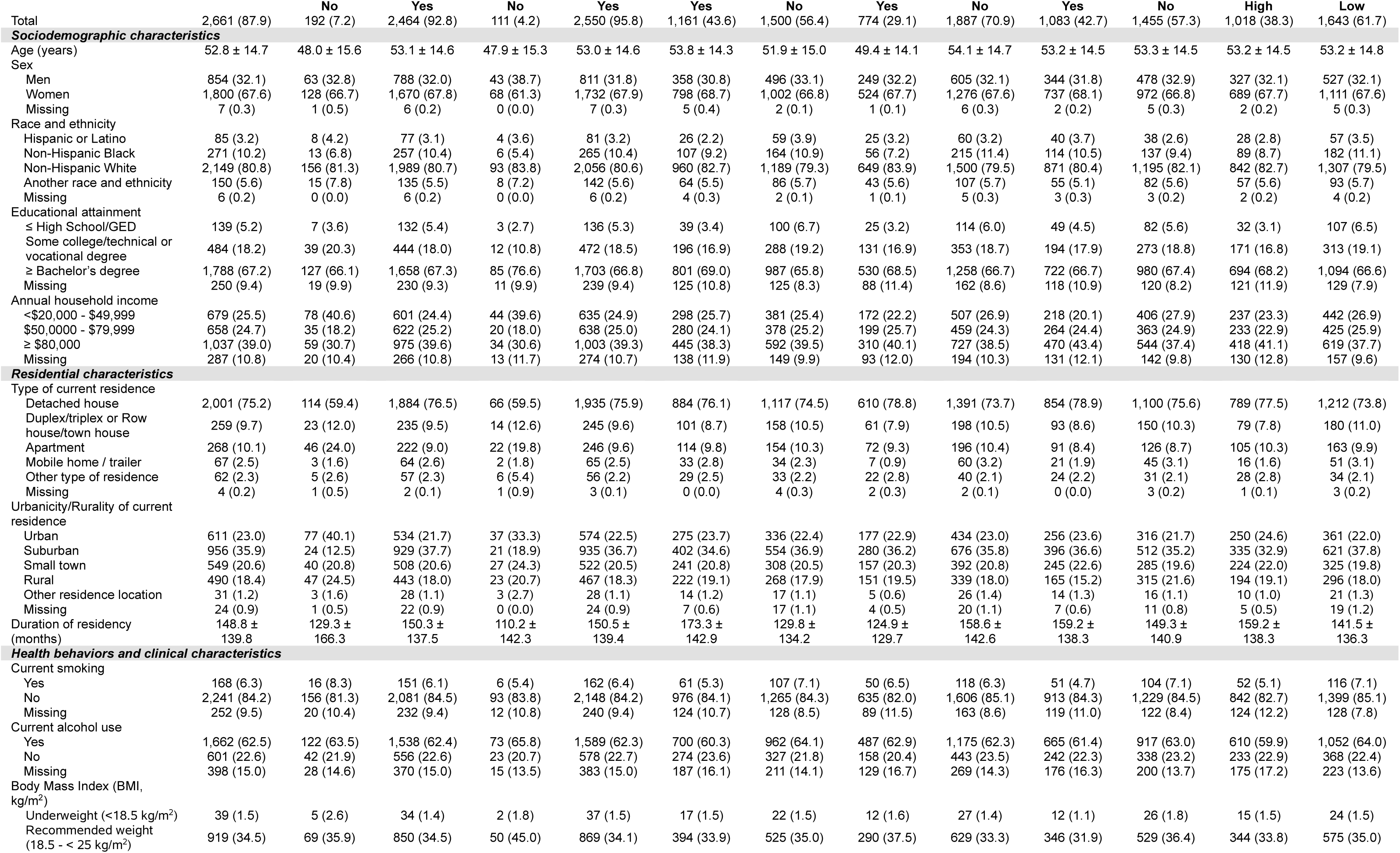
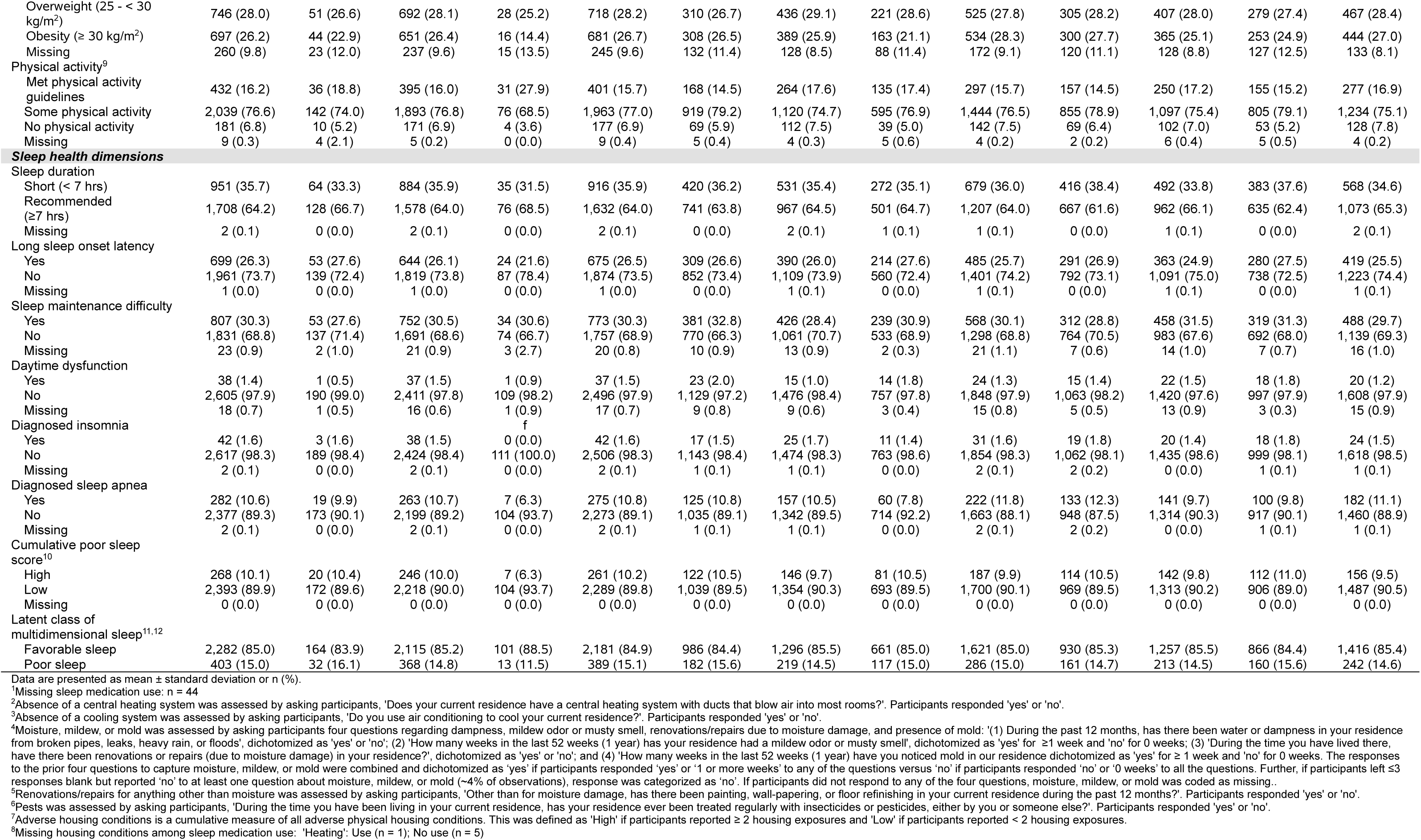
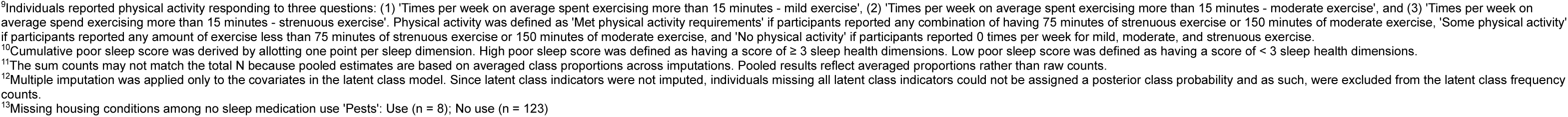
Sociodemographic characteristics, health behaviors, clinical characteristics, residential characteristics, and sleep health dimensions of PEGS participants (n = 3,070) by housing condition and sleep medication use^1^.

| **Characteristic** | **Total** | **Heating<sup>2</sup>** |  | **Cooling<sup>3</sup>** |  | **Moisture, mildew, or mold<sup>4</sup>** |  | **Renovations/repairs for anything other than moisture<sup>5</sup>** |  | **Pests<sup>6</sup>** |  | **Adverse housing conditions<sup>7</sup>** |  |
|---|---|---|---|---|---|---|---|---|---|---|---|---|---|
| **Sleep medication use<sup>8</sup>** |  |  |  |  |  |  |  |  |  |  |  |  |  |
|  |  | **No** | **Yes** | **No** | **Yes** | **Yes** | **No** | **Yes** | **No** | **Yes** | **No** | **High** | **Low** |
| Total | 365 (12.1) | 14 (3.8) | 350 (96.2) | 8 (2.2) | 357 (97.8) | 167 (45.8) | 198 (54.2) | 121 (33.2) | 244 (66.8) | 183 (51.3) | 174 (48.7) | 151 (41.4) | 214 (58.6) |
| ***Sociodemographic characteristics*** |  |  |  |  |  |  |  |  |  |  |  |  |  |
| Age (years) | 56.7 ± 13.0 | 50.2 ± 10.4 | 57.0 ± 13.1 | 51.1 ± 12.7 | 56.8 ± 13.0 | 55.7 ± 12.8 | 57.5 ± 13.1 | 54.5 ± 13.1 | 57.8 ± 12.8 | 56.4 ± 12.8 | 57.6 ± 12.8 | 54.1 ± 13.4 | 58.6 ± 12.4 |
| Sex |  |  |  |  |  |  |  |  |  |  |  |  |  |
| Men | 85 (23.3) | 3 (21.4) | 82 (23.4) | 4 (50.0) | 81 (22.7) | 32 (19.2) | 53 (26.8) | 29 (24.0) | 56 (23.0) | 41 (22.4) | 43 (24.7) | 32 (21.2) | 53 (24.8) |
| Women | 277 (75.9) | 10 (71.4) | 266 (76.0) | 4 (50.0) | 273 (76.5) | 134 (80.2) | 143 (72.2) | 91 (75.2) | 186 (76.2) | 142 (77.6) | 128 (73.6) | 119 (78.8) | 158 (73.8) |
| Missing | 3 (0.8) | 1 (7.1) | 2 (0.6) | 0 (0.0) | 3 (0.8) | 1 (0.6) | 2 (1.0) | 1 (0.8) | 2 (0.8) | 0 (0.0) | 3 (1.7) | 0 (0.0) | 3 (1.4) |
| Race and ethnicity |  |  |  |  |  |  |  |  |  |  |  |  |  |
| Hispanic or Latino | 4 (1.1) | 0 (0.0) | 4 (1.1) | 0 (0.0) | 4 (1.1) | 0 (0.0) | 4 (2.0) | 3 (2.5) | 1 (0.4) | 1 (0.5) | 3 (1.7) | 1 (0.7) | 3 (1.4) |
| Non-Hispanic Black | 20 (5.5) | 0 (0.0) | 19 (5.4) | 0 (0.0) | 20 (5.6) | 10 (6.0) | 10 (5.1) | 8 (6.6) | 12 (4.9) | 15 (8.2) | 4 (2.3) | 12 (7.9) | 8 (3.7) |
| Non-Hispanic White | 318 (87.1) | 13 (92.9) | 305 (87.1) | 8 (100.0) | 310 (86.8) | 145 (86.8) | 173 (87.4) | 97 (80.2) | 221 (90.6) | 156 (85.2) | 156 (89.7) | 125 (82.8) | 193 (90.2) |
| Another race and ethnicity | 21 (5.8) | 1 (7.1) | 20 (5.7) | 0 (0.0) | 21 (5.9) | 11 (6.6) | 10 (5.1) | 12 (9.9) | 9 (3.7) | 11 (6.0) | 9 (5.2) | 13 (8.6) | 8 (3.7) |
| Missing | 2 (0.5) | 0 (0.0) | 2 (0.6) | 0 (0.0) | 2 (0.6) | 1 (0.6) | 1 (0.5) | 1 (0.8) | 1 (0.4) | 0 (0.0) | 2 (1.1) | 0 (0.0) | 2 (0.9) |
| Educational attainment |  |  |  |  |  |  |  |  |  |  |  |  |  |
| ≤ High School/GED | 17 (4.7) | 1 (7.1) | 16 (4.6) | 0 (0.0) | 17 (4.8) | 4 (2.4) | 13 (6.6) | 7 (5.8) | 10 (4.1) | 9 (4.9) | 8 (4.6) | 5 (3.3) | 12 (5.6) |
| Some college/technical or vocational degree | 102 (27.9) | 4 (28.6) | 97 (27.7) | 2 (25.0) | 100 (28.0) | 44 (26.3) | 58 (29.3) | 33 (27.3) | 69 (28.3) | 57 (31.1) | 44 (25.3) | 44 (29.1) | 58 (27.1) |
| ≥ Bachelor’s degree | 215 (58.9) | 8 (57.1) | 207 (59.1) | 6 (75.0) | 209 (58.5) | 106 (63.5) | 109 (55.1) | 71 (58.7) | 144 (59.0) | 103 (56.3) | 105 (60.3) | 92 (60.9) | 123 (57.5) |
| Missing | 31 (8.5) | 1 (7.1) | 30 (8.6) | 0 (0.0) | 31 (8.7) | 13 (7.8) | 18 (9.1) | 10 (8.3) | 21 (8.6) | 14 (7.7) | 17 (9.8) | 10 (6.6) | 21 (9.8) |
| Annual household income |  |  |  |  |  |  |  |  |  |  |  |  |  |
| <\$20,000 - \$49,999 | 91 (24.9) | 6 (42.9) | 85 (24.3) | 4 (50.0) | 87 (24.4) | 46 (27.5) | 45 (22.7) | 23 (19.0) | 68 (27.9) | 46 (25.1) | 44 (25.3) | 39 (25.8) | 52 (24.3) |
| \$50,0000 - \$79,999 | 91 (24.9) | 3 (21.4) | 87 (24.9) | 1 (12.5) | 90 (25.2) | 32 (19.2) | 59 (29.8) | 34 (28.1) | 57 (23.4) | 39 (21.3) | 49 (28.2) | 34 (22.5) | 57 (26.6) |
| ≥ \$80,000 | 144 (39.5) | 4 (28.6) | 140 (40.0) | 3 (37.5) | 141 (39.5) | 73 (43.7) | 71 (35.9) | 52 (43.0) | 92 (37.7) | 80 (43.7) | 61 (35.1) | 66 (43.7) | 78 (36.4) |
| Missing | 39 (10.7) | 1 (7.1) | 38 (10.9) | 0 (0.0) | 39 (10.9) | 16 (9.6) | 23 (11.6) | 12 (9.9) | 27 (11.1) | 18 (9.8) | 20 (11.5) | 12 (7.9) | 27 (12.6) |
| ***Residential characteristics*** |  |  |  |  |  |  |  |  |  |  |  |  |  |
| Type of current residence |  |  |  |  |  |  |  |  |  |  |  |  |  |
| Detached house | 276 (75.6) | 8 (57.1) | 267 (76.3) | 6 (75.0) | 270 (75.6) | 128 (76.6) | 148 (74.7) | 99 (81.8) | 177 (72.5) | 141 (77.0) | 132 (75.9) | 118 (78.1) | 158 (73.8) |
| Duplex/triplex or Row house/town house | 31 (8.5) | 1 (7.1) | 30 (8.6) | 1 (12.5) | 30 (8.4) | 13 (7.8) | 18 (9.1) | 9 (7.4) | 22 (9.0) | 13 (7.1) | 17 (9.8) | 9 (6.0) | 22 (10.3) |
| Apartment | 28 (7.7) | 3 (21.4) | 25 (7.1) | 1 (12.5) | 27 (7.6) | 14 (8.4) | 14 (7.1) | 6 (5.0) | 22 (9.0) | 13 (7.1) | 11 (6.3) | 13 (8.6) | 15 (7.0) |
| Mobile home / trailer | 16 (4.4) | 1 (7.1) | 15 (4.3) | 0 (0.0) | 16 (4.5) | 8 (4.8) | 8 (4.0) | 4 (3.3) | 12 (4.9) | 9 (4.9) | 7 (4.0) | 7 (4.6) | 9 (4.2) |
| Other type of residence | 13 (3.6) | 1 (7.1) | 12 (3.4) | 0 (0.0) | 13 (3.6) | 4 (2.4) | 9 (4.5) | 2 (1.7) | 11 (4.5) | 6 (3.3) | 7 (4.0) | 3 (2.0) | 10 (4.7) |
| Missing | 1 (0.3) | 0 (0.0) | 1 (0.3) | 0 (0.0) | 1 (0.3) | 0 (0.0) | 1 (0.5) | 1 (0.8) | 0 (0.0) | 1 (0.5) | 0 (0.0) | 1 (0.7) | 0 (0.0) |
| Urbanicity/Rurality of current residence |  |  |  |  |  |  |  |  |  |  |  |  |  |
| Urban | 75 (20.5) | 4 (28.6) | 71 (20.3) | 2 (25.0) | 73 (20.4) | 36 (21.6) | 39 (19.7) | 21 (17.4) | 54 (22.1) | 45 (24.6) | 25 (14.4) | 35 (23.2) | 40 (18.7) |
| Suburban | 114 (31.2) | 4 (28.6) | 110 (31.4) | 1 (12.5) | 113 (31.7) | 56 (33.5) | 58 (29.3) | 34 (28.1) | 80 (32.8) | 58 (31.7) | 54 (31.0) | 50 (33.1) | 64 (29.9) |
| Small town | 103 (28.2) | 3 (21.4) | 99 (28.3) | 1 (12.5) | 102 (28.6) | 48 (28.7) | 55 (27.8) | 40 (33.1) | 63 (25.8) | 45 (24.6) | 57 (32.8) | 40 (26.5) | 63 (29.4) |
| Rural | 66 (18.1) | 3 (21.4) | 63 (18.0) | 4 (50.0) | 62 (17.4) | 24 (14.4) | 42 (21.2) | 23 (19.0) | 43 (17.6) | 31 (16.9) | 35 (20.1) | 23 (15.2) | 43 (20.1) |
| Other residence location | 3 (0.8) | 0 (0.0) | 3 (0.9) | 0 (0.0) | 3 (0.8) | 1 (0.6) | 2 (1.0) | 1 (0.8) | 2 (0.8) | 1 (0.5) | 2 (1.1) | 1 (0.7) | 2 (0.9) |
| Missing | 4 (1.1) | 0 (0.0) | 4 (1.1) | 0 (0.0) | 4 (1.1) | 2 (1.2) | 2 (1.0) | 2 (1.7) | 2 (0.8) | 3 (1.6) | 1 (0.6) | 2 (1.3) | 2 (0.9) |
| Duration of residency (months) | 160.1 ± 131.3 | 134.5 ± 115.8 | 160.8 ± 132.0 | 178.5 ± 226.2 | 159.6 ± 128.8 | 164.2 ± 123.9 | 156.5 ± 137.5 | 142.0 ± 122.7 | 169.1 ± 134.8 | 157.3 ± 129.2 | 168.0 ± 133.3 | 153.6 ± 129.1 | 164.7 ± 133.0 |
| ***Health behaviors and clinical characteristics*** |  |  |  |  |  |  |  |  |  |  |  |  |  |
| Current smoking |  |  |  |  |  |  |  |  |  |  |  |  |  |
| Yes | 28 (7.7) | 2 (14.3) | 26 (7.4) | 1 (12.5) | 27 (7.6) | 16 (9.6) | 12 (6.1) | 9 (7.4) | 19 (7.8) | 15 (8.2) | 12 (6.9) | 14 (9.3) | 14 (6.5) |
| No | 303 (83.0) | 11 (78.6) | 291 (83.1) | 7 (87.5) | 296 (82.9) | 138 (82.6) | 165 (83.3) | 100 (82.6) | 203 (83.2) | 153 (83.6) | 143 (82.2) | 126 (83.4) | 177 (82.7) |
| Missing | 34 (9.3) | 1 (7.1) | 33 (9.4) | 0 (0.0) | 34 (9.5) | 13 (7.8) | 21 (10.6) | 12 (9.9) | 22 (9.0) | 15 (8.2) | 19 (10.9) | 11 (7.3) | 23 (10.7) |
|  |  | **No** | **Yes** | **No** | **Yes** | **Yes** | **No** | **Yes** | **No** | **Yes** | **No** | **High** | **Low** |
| Total | 2,661 (87.9) | 192 (7.2) | 2,464 (92.8) | 111 (4.2) | 2,550 (95.8) | 1,161 (43.6) | 1,500 (56.4) | 774 (29.1) | 1,887 (70.9) | 1,083 (42.7) | 1,455 (57.3) | 1,018 (38.3) | 1,643 (61.7) |
| ***Sociodemographic characteristics*** |  |  |  |  |  |  |  |  |  |  |  |  |  |
| Age (years) | 52.8 ± 14.7 | 48.0 ± 15.6 | 53.1 ± 14.6 | 47.9 ± 15.3 | 53.0 ± 14.6 | 53.8 ± 14.3 | 51.9 ± 15.0 | 49.4 ± 14.1 | 54.1 ± 14.7 | 53.2 ± 14.5 | 53.3 ± 14.5 | 53.2 ± 14.5 | 53.2 ± 14.8 |
| Sex |  |  |  |  |  |  |  |  |  |  |  |  |  |
| Men | 854 (32.1) | 63 (32.8) | 788 (32.0) | 43 (38.7) | 811 (31.8) | 358 (30.8) | 496 (33.1) | 249 (32.2) | 605 (32.1) | 344 (31.8) | 478 (32.9) | 327 (32.1) | 527 (32.1) |
| Women | 1,800 (67.6) | 128 (66.7) | 1,670 (67.8) | 68 (61.3) | 1,732 (67.9) | 798 (68.7) | 1,002 (66.8) | 524 (67.7) | 1,276 (67.6) | 737 (68.1) | 972 (66.8) | 689 (67.7) | 1,111 (67.6) |
| Missing | 7 (0.3) | 1 (0.5) | 6 (0.2) | 0 (0.0) | 7 (0.3) | 5 (0.4) | 2 (0.1) | 1 (0.1) | 6 (0.3) | 2 (0.2) | 5 (0.3) | 2 (0.2) | 5 (0.3) |
| Race and ethnicity |  |  |  |  |  |  |  |  |  |  |  |  |  |
| Hispanic or Latino | 85 (3.2) | 8 (4.2) | 77 (3.1) | 4 (3.6) | 81 (3.2) | 26 (2.2) | 59 (3.9) | 25 (3.2) | 60 (3.2) | 40 (3.7) | 38 (2.6) | 28 (2.8) | 57 (3.5) |
| Non-Hispanic Black | 271 (10.2) | 13 (6.8) | 257 (10.4) | 6 (5.4) | 265 (10.4) | 107 (9.2) | 164 (10.9) | 56 (7.2) | 215 (11.4) | 114 (10.5) | 137 (9.4) | 89 (8.7) | 182 (11.1) |
| Non-Hispanic White | 2,149 (80.8) | 156 (81.3) | 1,989 (80.7) | 93 (83.8) | 2,056 (80.6) | 960 (82.7) | 1,189 (79.3) | 649 (83.9) | 1,500 (79.5) | 871 (80.4) | 1,195 (82.1) | 842 (82.7) | 1,307 (79.5) |
| Another race and ethnicity | 150 (5.6) | 15 (7.8) | 135 (5.5) | 8 (7.2) | 142 (5.6) | 64 (5.5) | 86 (5.7) | 43 (5.6) | 107 (5.7) | 55 (5.1) | 82 (5.6) | 57 (5.6) | 93 (5.7) |
| Missing | 6 (0.2) | 0 (0.0) | 6 (0.2) | 0 (0.0) | 6 (0.2) | 4 (0.3) | 2 (0.1) | 1 (0.1) | 5 (0.3) | 3 (0.3) | 3 (0.2) | 2 (0.2) | 4 (0.2) |
| Educational attainment |  |  |  |  |  |  |  |  |  |  |  |  |  |
| ≤ High School/GED | 139 (5.2) | 7 (3.6) | 132 (5.4) | 3 (2.7) | 136 (5.3) | 39 (3.4) | 100 (6.7) | 25 (3.2) | 114 (6.0) | 49 (4.5) | 82 (5.6) | 32 (3.1) | 107 (6.5) |
| Some college/technical or vocational degree | 484 (18.2) | 39 (20.3) | 444 (18.0) | 12 (10.8) | 472 (18.5) | 196 (16.9) | 288 (19.2) | 131 (16.9) | 353 (18.7) | 194 (17.9) | 273 (18.8) | 171 (16.8) | 313 (19.1) |
| ≥ Bachelor’s degree | 1,788 (67.2) | 127 (66.1) | 1,658 (67.3) | 85 (76.6) | 1,703 (66.8) | 801 (69.0) | 987 (65.8) | 530 (68.5) | 1,258 (66.7) | 722 (66.7) | 980 (67.4) | 694 (68.2) | 1,094 (66.6) |
| Missing | 250 (9.4) | 19 (9.9) | 230 (9.3) | 11 (9.9) | 239 (9.4) | 125 (10.8) | 125 (8.3) | 88 (11.4) | 162 (8.6) | 118 (10.9) | 120 (8.2) | 121 (11.9) | 129 (7.9) |
| Annual household income |  |  |  |  |  |  |  |  |  |  |  |  |  |
| <\$20,000 - \$49,999 | 679 (25.5) | 78 (40.6) | 601 (24.4) | 44 (39.6) | 635 (24.9) | 298 (25.7) | 381 (25.4) | 172 (22.2) | 507 (26.9) | 218 (20.1) | 406 (27.9) | 237 (23.3) | 442 (26.9) |
| \$50,0000 - \$79,999 | 658 (24.7) | 35 (18.2) | 622 (25.2) | 20 (18.0) | 638 (25.0) | 280 (24.1) | 378 (25.2) | 199 (25.7) | 459 (24.3) | 264 (24.4) | 363 (24.9) | 233 (22.9) | 425 (25.9) |
| ≥ \$80,000 | 1,037 (39.0) | 59 (30.7) | 975 (39.6) | 34 (30.6) | 1,003 (39.3) | 445 (38.3) | 592 (39.5) | 310 (40.1) | 727 (38.5) | 470 (43.4) | 544 (37.4) | 418 (41.1) | 619 (37.7) |
| Missing | 287 (10.8) | 20 (10.4) | 266 (10.8) | 13 (11.7) | 274 (10.7) | 138 (11.9) | 149 (9.9) | 93 (12.0) | 194 (10.3) | 131 (12.1) | 142 (9.8) | 130 (12.8) | 157 (9.6) |
| ***Residential characteristics*** |  |  |  |  |  |  |  |  |  |  |  |  |  |
| Type of current residence |  |  |  |  |  |  |  |  |  |  |  |  |  |
| Detached house | 2,001 (75.2) | 114 (59.4) | 1,884 (76.5) | 66 (59.5) | 1,935 (75.9) | 884 (76.1) | 1,117 (74.5) | 610 (78.8) | 1,391 (73.7) | 854 (78.9) | 1,100 (75.6) | 789 (77.5) | 1,212 (73.8) |
| Duplex/triplex or Row house/town house | 259 (9.7) | 23 (12.0) | 235 (9.5) | 14 (12.6) | 245 (9.6) | 101 (8.7) | 158 (10.5) | 61 (7.9) | 198 (10.5) | 93 (8.6) | 150 (10.3) | 79 (7.8) | 180 (11.0) |
| Apartment | 268 (10.1) | 46 (24.0) | 222 (9.0) | 22 (19.8) | 246 (9.6) | 114 (9.8) | 154 (10.3) | 72 (9.3) | 196 (10.4) | 91 (8.4) | 126 (8.7) | 105 (10.3) | 163 (9.9) |
| Mobile home / trailer | 67 (2.5) | 3 (1.6) | 64 (2.6) | 2 (1.8) | 65 (2.5) | 33 (2.8) | 34 (2.3) | 7 (0.9) | 60 (3.2) | 21 (1.9) | 45 (3.1) | 16 (1.6) | 51 (3.1) |
| Other type of residence | 62 (2.3) | 5 (2.6) | 57 (2.3) | 6 (5.4) | 56 (2.2) | 29 (2.5) | 33 (2.2) | 22 (2.8) | 40 (2.1) | 24 (2.2) | 31 (2.1) | 28 (2.8) | 34 (2.1) |
| Missing | 4 (0.2) | 1 (0.5) | 2 (0.1) | 1 (0.9) | 3 (0.1) | 0 (0.0) | 4 (0.3) | 2 (0.3) | 2 (0.1) | 0 (0.0) | 3 (0.2) | 1 (0.1) | 3 (0.2) |
| Urbanicity/Rurality of current residence |  |  |  |  |  |  |  |  |  |  |  |  |  |
| Urban | 611 (23.0) | 77 (40.1) | 534 (21.7) | 37 (33.3) | 574 (22.5) | 275 (23.7) | 336 (22.4) | 177 (22.9) | 434 (23.0) | 256 (23.6) | 316 (21.7) | 250 (24.6) | 361 (22.0) |
| Suburban | 956 (35.9) | 24 (12.5) | 929 (37.7) | 21 (18.9) | 935 (36.7) | 402 (34.6) | 554 (36.9) | 280 (36.2) | 676 (35.8) | 396 (36.6) | 512 (35.2) | 335 (32.9) | 621 (37.8) |
| Small town | 549 (20.6) | 40 (20.8) | 508 (20.6) | 27 (24.3) | 522 (20.5) | 241 (20.8) | 308 (20.5) | 157 (20.3) | 392 (20.8) | 245 (22.6) | 285 (19.6) | 224 (22.0) | 325 (19.8) |
| Rural | 490 (18.4) | 47 (24.5) | 443 (18.0) | 23 (20.7) | 467 (18.3) | 222 (19.1) | 268 (17.9) | 151 (19.5) | 339 (18.0) | 165 (15.2) | 315 (21.6) | 194 (19.1) | 296 (18.0) |
| Other residence location | 31 (1.2) | 3 (1.6) | 28 (1.1) | 3 (2.7) | 28 (1.1) | 14 (1.2) | 17 (1.1) | 5 (0.6) | 26 (1.4) | 14 (1.3) | 16 (1.1) | 10 (1.0) | 21 (1.3) |
| Missing | 24 (0.9) | 1 (0.5) | 22 (0.9) | 0 (0.0) | 24 (0.9) | 7 (0.6) | 17 (1.1) | 4 (0.5) | 20 (1.1) | 7 (0.6) | 11 (0.8) | 5 (0.5) | 19 (1.2) |
| Duration of residency (months) | 148.8 ± 139.8 | 129.3 ± 166.3 | 150.3 ± 137.5 | 110.2 ± 142.3 | 150.5 ± 139.4 | 173.3 ± 142.9 | 129.8 ± 134.2 | 124.9 ± 129.7 | 158.6 ± 142.6 | 159.2 ± 138.3 | 149.3 ± 140.9 | 159.2 ± 138.3 | 141.5 ± 136.3 |
| ***Health behaviors and clinical characteristics*** |  |  |  |  |  |  |  |  |  |  |  |  |  |
| Current smoking |  |  |  |  |  |  |  |  |  |  |  |  |  |
| Yes | 168 (6.3) | 16 (8.3) | 151 (6.1) | 6 (5.4) | 162 (6.4) | 61 (5.3) | 107 (7.1) | 50 (6.5) | 118 (6.3) | 51 (4.7) | 104 (7.1) | 52 (5.1) | 116 (7.1) |
| No | 2,241 (84.2) | 156 (81.3) | 2,081 (84.5) | 93 (83.8) | 2,148 (84.2) | 976 (84.1) | 1,265 (84.3) | 635 (82.0) | 1,606 (85.1) | 913 (84.3) | 1,229 (84.5) | 842 (82.7) | 1,399 (85.1) |
| Missing | 252 (9.5) | 20 (10.4) | 232 (9.4) | 12 (10.8) | 240 (9.4) | 124 (10.7) | 128 (8.5) | 89 (11.5) | 163 (8.6) | 119 (11.0) | 122 (8.4) | 124 (12.2) | 128 (7.8) |
| Current alcohol use |  |  |  |  |  |  |  |  |  |  |  |  |  |
| Yes | 1,662 (62.5) | 122 (63.5) | 1,538 (62.4) | 73 (65.8) | 1,589 (62.3) | 700 (60.3) | 962 (64.1) | 487 (62.9) | 1,175 (62.3) | 665 (61.4) | 917 (63.0) | 610 (59.9) | 1,052 (64.0) |
| No | 601 (22.6) | 42 (21.9) | 556 (22.6) | 23 (20.7) | 578 (22.7) | 274 (23.6) | 327 (21.8) | 158 (20.4) | 443 (23.5) | 242 (22.3) | 338 (23.2) | 233 (22.9) | 368 (22.4) |
| Missing | 398 (15.0) | 28 (14.6) | 370 (15.0) | 15 (13.5) | 383 (15.0) | 187 (16.1) | 211 (14.1) | 129 (16.7) | 269 (14.3) | 176 (16.3) | 200 (13.7) | 175 (17.2) | 223 (13.6) |
| Body Mass Index (BMI, kg/m<sup>2</sup>) |  |  |  |  |  |  |  |  |  |  |  |  |  |
| Underweight (<18.5 kg/m<sup>2</sup>) | 39 (1.5) | 5 (2.6) | 34 (1.4) | 2 (1.8) | 37 (1.5) | 17 (1.5) | 22 (1.5) | 12 (1.6) | 27 (1.4) | 12 (1.1) | 26 (1.8) | 15 (1.5) | 24 (1.5) |
| Recommended weight (18.5 - < 25 kg/m<sup>2</sup>) | 919 (34.5) | 69 (35.9) | 850 (34.5) | 50 (45.0) | 869 (34.1) | 394 (33.9) | 525 (35.0) | 290 (37.5) | 629 (33.3) | 346 (31.9) | 529 (36.4) | 344 (33.8) | 575 (35.0) |
| Overweight (25 - < 30 kg/m<sup>2</sup>) | 746 (28.0) | 51 (26.6) | 692 (28.1) | 28 (25.2) | 718 (28.2) | 310 (26.7) | 436 (29.1) | 221 (28.6) | 525 (27.8) | 305 (28.2) | 407 (28.0) | 279 (27.4) | 467 (28.4) |
| Obesity (≥ 30 kg/m<sup>2</sup>) | 697 (26.2) | 44 (22.9) | 651 (26.4) | 16 (14.4) | 681 (26.7) | 308 (26.5) | 389 (25.9) | 163 (21.1) | 534 (28.3) | 300 (27.7) | 365 (25.1) | 253 (24.9) | 444 (27.0) |
| Missing | 260 (9.8) | 23 (12.0) | 237 (9.6) | 15 (13.5) | 245 (9.6) | 132 (11.4) | 128 (8.5) | 88 (11.4) | 172 (9.1) | 120 (11.1) | 128 (8.8) | 127 (12.5) | 133 (8.1) |
| Physical activity<sup>9</sup> |  |  |  |  |  |  |  |  |  |  |  |  |  |
| Met physical activity guidelines | 432 (16.2) | 36 (18.8) | 395 (16.0) | 31 (27.9) | 401 (15.7) | 168 (14.5) | 264 (17.6) | 135 (17.4) | 297 (15.7) | 157 (14.5) | 250 (17.2) | 155 (15.2) | 277 (16.9) |
| Some physical activity | 2,039 (76.6) | 142 (74.0) | 1,893 (76.8) | 76 (68.5) | 1,963 (77.0) | 919 (79.2) | 1,120 (74.7) | 595 (76.9) | 1,444 (76.5) | 855 (78.9) | 1,097 (75.4) | 805 (79.1) | 1,234 (75.1) |
| No physical activity | 181 (6.8) | 10 (5.2) | 171 (6.9) | 4 (3.6) | 177 (6.9) | 69 (5.9) | 112 (7.5) | 39 (5.0) | 142 (7.5) | 69 (6.4) | 102 (7.0) | 53 (5.2) | 128 (7.8) |
| Missing | 9 (0.3) | 4 (2.1) | 5 (0.2) | 0 (0.0) | 9 (0.4) | 5 (0.4) | 4 (0.3) | 5 (0.6) | 4 (0.2) | 2 (0.2) | 6 (0.4) | 5 (0.5) | 4 (0.2) |
| ***Sleep health dimensions*** |  |  |  |  |  |  |  |  |  |  |  |  |  |
| Sleep duration |  |  |  |  |  |  |  |  |  |  |  |  |  |
| Short (< 7 hrs) | 951 (35.7) | 64 (33.3) | 884 (35.9) | 35 (31.5) | 916 (35.9) | 420 (36.2) | 531 (35.4) | 272 (35.1) | 679 (36.0) | 416 (38.4) | 492 (33.8) | 383 (37.6) | 568 (34.6) |
| Recommended (≥7 hrs) | 1,708 (64.2) | 128 (66.7) | 1,578 (64.0) | 76 (68.5) | 1,632 (64.0) | 741 (63.8) | 967 (64.5) | 501 (64.7) | 1,207 (64.0) | 667 (61.6) | 962 (66.1) | 635 (62.4) | 1,073 (65.3) |
| Missing | 2 (0.1) | 0 (0.0) | 2 (0.1) | 0 (0.0) | 2 (0.1) | 0 (0.0) | 2 (0.1) | 1 (0.1) | 1 (0.1) | 0 (0.0) | 1 (0.1) | 0 (0.0) | 2 (0.1) |
| Long sleep onset latency |  |  |  |  |  |  |  |  |  |  |  |  |  |
| Yes | 699 (26.3) | 53 (27.6) | 644 (26.1) | 24 (21.6) | 675 (26.5) | 309 (26.6) | 390 (26.0) | 214 (27.6) | 485 (25.7) | 291 (26.9) | 363 (24.9) | 280 (27.5) | 419 (25.5) |
| No | 1,961 (73.7) | 139 (72.4) | 1,819 (73.8) | 87 (78.4) | 1,874 (73.5) | 852 (73.4) | 1,109 (73.9) | 560 (72.4) | 1,401 (74.2) | 792 (73.1) | 1,091 (75.0) | 738 (72.5) | 1,223 (74.4) |
| Missing | 1 (0.0) | 0 (0.0) | 1 (0.0) | 0 (0.0) | 1 (0.0) | 0 (0.0) | 1 (0.1) | 0 (0.0) | 1 (0.1) | 0 (0.0) | 1 (0.1) | 0 (0.0) | 1 (0.1) |
| Sleep maintenance difficulty |  |  |  |  |  |  |  |  |  |  |  |  |  |
| Yes | 807 (30.3) | 53 (27.6) | 752 (30.5) | 34 (30.6) | 773 (30.3) | 381 (32.8) | 426 (28.4) | 239 (30.9) | 568 (30.1) | 312 (28.8) | 458 (31.5) | 319 (31.3) | 488 (29.7) |
| No | 1,831 (68.8) | 137 (71.4) | 1,691 (68.6) | 74 (66.7) | 1,757 (68.9) | 770 (66.3) | 1,061 (70.7) | 533 (68.9) | 1,298 (68.8) | 764 (70.5) | 983 (67.6) | 692 (68.0) | 1,139 (69.3) |
| Missing | 23 (0.9) | 2 (1.0) | 21 (0.9) | 3 (2.7) | 20 (0.8) | 10 (0.9) | 13 (0.9) | 2 (0.3) | 21 (1.1) | 7 (0.6) | 14 (1.0) | 7 (0.7) | 16 (1.0) |
| Daytime dysfunction |  |  |  |  |  |  |  |  |  |  |  |  |  |
| Yes | 38 (1.4) | 1 (0.5) | 37 (1.5) | 1 (0.9) | 37 (1.5) | 23 (2.0) | 15 (1.0) | 14 (1.8) | 24 (1.3) | 15 (1.4) | 22 (1.5) | 18 (1.8) | 20 (1.2) |
| No | 2,605 (97.9) | 190 (99.0) | 2,411 (97.8) | 109 (98.2) | 2,496 (97.9) | 1,129 (97.2) | 1,476 (98.4) | 757 (97.8) | 1,848 (97.9) | 1,063 (98.2) | 1,420 (97.6) | 997 (97.9) | 1,608 (97.9) |
| Missing | 18 (0.7) | 1 (0.5) | 16 (0.6) | 1 (0.9) | 17 (0.7) | 9 (0.8) | 9 (0.6) | 3 (0.4) | 15 (0.8) | 5 (0.5) | 13 (0.9) | 3 (0.3) | 15 (0.9) |
| Diagnosed insomnia |  |  |  | f |  |  |  |  |  |  |  |  |  |
| Yes | 42 (1.6) | 3 (1.6) | 38 (1.5) | 0 (0.0) | 42 (1.6) | 17 (1.5) | 25 (1.7) | 11 (1.4) | 31 (1.6) | 19 (1.8) | 20 (1.4) | 18 (1.8) | 24 (1.5) |
| No | 2,617 (98.3) | 189 (98.4) | 2,424 (98.4) | 111 (100.0) | 2,506 (98.3) | 1,143 (98.4) | 1,474 (98.3) | 763 (98.6) | 1,854 (98.3) | 1,062 (98.1) | 1,435 (98.6) | 999 (98.1) | 1,618 (98.5) |
| Missing | 2 (0.1) | 0 (0.0) | 2 (0.1) | 0 (0.0) | 2 (0.1) | 1 (0.1) | 1 (0.1) | 0 (0.0) | 2 (0.1) | 2 (0.2) | 0 (0.0) | 1 (0.1) | 1 (0.1) |
| Diagnosed sleep apnea |  |  |  |  |  |  |  |  |  |  |  |  |  |
| Yes | 282 (10.6) | 19 (9.9) | 263 (10.7) | 7 (6.3) | 275 (10.8) | 125 (10.8) | 157 (10.5) | 60 (7.8) | 222 (11.8) | 133 (12.3) | 141 (9.7) | 100 (9.8) | 182 (11.1) |
| No | 2,377 (89.3) | 173 (90.1) | 2,199 (89.2) | 104 (93.7) | 2,273 (89.1) | 1,035 (89.1) | 1,342 (89.5) | 714 (92.2) | 1,663 (88.1) | 948 (87.5) | 1,314 (90.3) | 917 (90.1) | 1,460 (88.9) |
| Missing | 2 (0.1) | 0 (0.0) | 2 (0.1) | 0 (0.0) | 2 (0.1) | 1 (0.1) | 1 (0.1) | 0 (0.0) | 2 (0.1) | 2 (0.2) | 0 (0.0) | 1 (0.1) | 1 (0.1) |
| Cumulative poor sleep score<sup>10</sup> |  |  |  |  |  |  |  |  |  |  |  |  |  |
| High | 268 (10.1) | 20 (10.4) | 246 (10.0) | 7 (6.3) | 261 (10.2) | 122 (10.5) | 146 (9.7) | 81 (10.5) | 187 (9.9) | 114 (10.5) | 142 (9.8) | 112 (11.0) | 156 (9.5) |
| Low | 2,393 (89.9) | 172 (89.6) | 2,218 (90.0) | 104 (93.7) | 2,289 (89.8) | 1,039 (89.5) | 1,354 (90.3) | 693 (89.5) | 1,700 (90.1) | 969 (89.5) | 1,313 (90.2) | 906 (89.0) | 1,487 (90.5) |
| Missing | 0 (0.0) | 0 (0.0) | 0 (0.0) | 0 (0.0) | 0 (0.0) | 0 (0.0) | 0 (0.0) | 0 (0.0) | 0 (0.0) | 0 (0.0) | 0 (0.0) | 0 (0.0) | 0 (0.0) |
| Latent class of multidimensional sleep<sup>11,12</sup> |  |  |  |  |  |  |  |  |  |  |  |  |  |
| Favorable sleep | 2,282 (85.0) | 164 (83.9) | 2,115 (85.2) | 101 (88.5) | 2,181 (84.9) | 986 (84.4) | 1,296 (85.5) | 661 (85.0) | 1,621 (85.0) | 930 (85.3) | 1,257 (85.5) | 866 (84.4) | 1,416 (85.4) |
| Poor sleep | 403 (15.0) | 32 (16.1) | 368 (14.8) | 13 (11.5) | 389 (15.1) | 182 (15.6) | 219 (14.5) | 117 (15.0) | 286 (15.0) | 161 (14.7) | 213 (14.5) | 160 (15.6) | 242 (14.6) |

Data are presented as mean ± standard deviation or n (%).
<sup>1</sup>Missing sleep medication use: n = 44
<sup>2</sup>Absence of a central heating system was assessed by asking participants, 'Does your current residence have a central heating system with ducts that blow air into most rooms?'. Participants responded 'yes' or 'no'.
<sup>3</sup>Absence of a cooling system was assessed by asking participants, 'Do you use air conditioning to cool your current residence?'. Participants responded 'yes' or 'no'.
<sup>4</sup>Moisture, mildew, or mold was assessed by asking participants four questions regarding dampness, mildew odor or musty smell, renovations/repairs due to moisture damage, and presence of mold: '(1) During the past 12 months, has there been water or dampness in your residence from broken pipes, leaks, heavy rain, or floods', dichotomized as 'yes' or 'no'; (2) 'How many weeks in the last 52 weeks (1 year) has your residence had a mildew odor or musty smell', dichotomized as 'yes' for ≥1 week and 'no' for 0 weeks; (3) 'During the time you have lived there, have there been renovations or repairs (due to moisture damage) in your residence?', dichotomized as 'yes' or 'no'; and (4) 'How many weeks in the last 52 weeks (1 year) have you noticed mold in our residence dichotomized as 'yes' for ≥ 1 week and 'no' for 0 weeks. The responses to the prior four questions to capture moisture, mildew, or mold were combined and dichotomized as ‘yes’ if participants responded ‘yes’ or ‘1 or more weeks’ to any of the questions versus ‘no’ if participants responded ‘no’ or ‘0 weeks’ to all the questions. Further, if participants left ≤3 responses blank but reported ‘no’ to at least one question about moisture, mildew, or mold (~4% of observations), response was categorized as ‘no’. If participants did not respond to any of the four questions, moisture, mildew, or mold was coded as missing..
<sup>5</sup>Renovations/repairs for anything other than moisture was assessed by asking participants, 'Other than for moisture damage, has there been painting, wall-papering, or floor refinishing in your current residence during the past 12 months?'. Participants responded 'yes' or 'no'.
<sup>6</sup>Pests was assessed by asking participants, 'During the time you have been living in your current residence, has your residence ever been treated regularly with insecticides or pesticides, either by you or someone else?'. Participants responded 'yes' or 'no'.
<sup>7</sup>Adverse housing conditions is a cumulative measure of all adverse physical housing conditions. This was defined as 'High' if participants reported ≥ 2 housing exposures and 'Low' if participants reported < 2 housing exposures.
<sup>8</sup>Missing housing conditions among sleep medication use: 'Heating': Use (n = 1); No use (n = 5)
<sup>9</sup>Individuals reported physical activity responding to three questions: (1) 'Times per week on average spent exercising more than 15 minutes - mild exercise', (2) 'Times per week on average spent exercising more than 15 minutes - moderate exercise', and (3) 'Times per week on average spend exercising more than 15 minutes - strenuous exercise'. Physical activity was defined as 'Met physical activity requirements' if participants reported any combination of having 75 minutes of strenuous exercise or 150 minutes of moderate exercise, 'Some physical activity' if participants reported any amount of exercise less than 75 minutes of strenuous exercise or 150 minutes of moderate exercise, and 'No physical activity' if participants reported 0 times per week for mild, moderate, and strenuous exercise.
<sup>10</sup>Cumulative poor sleep score was derived by allotting one point per sleep dimension. High poor sleep score was defined as having a score of ≥ 3 sleep health dimensions. Low poor sleep score was defined as having a score of < 3 sleep health dimensions.
<sup>11</sup>The sum counts may not match the total N because pooled estimates are based on averaged class proportions across imputations. Pooled results reflect averaged proportions rather than raw counts.
<sup>12</sup>Multiple imputation was applied only to the covariates in the latent class model. Since latent class indicators were not imputed, individuals missing all latent class indicators could not be assigned a posterior class probability and as such, were excluded from the latent class frequency counts.
<sup>13</sup>Missing housing conditions among no sleep medication use 'Pests': Use (n = 8); No use (n = 123)

**Supplemental Table 11.**
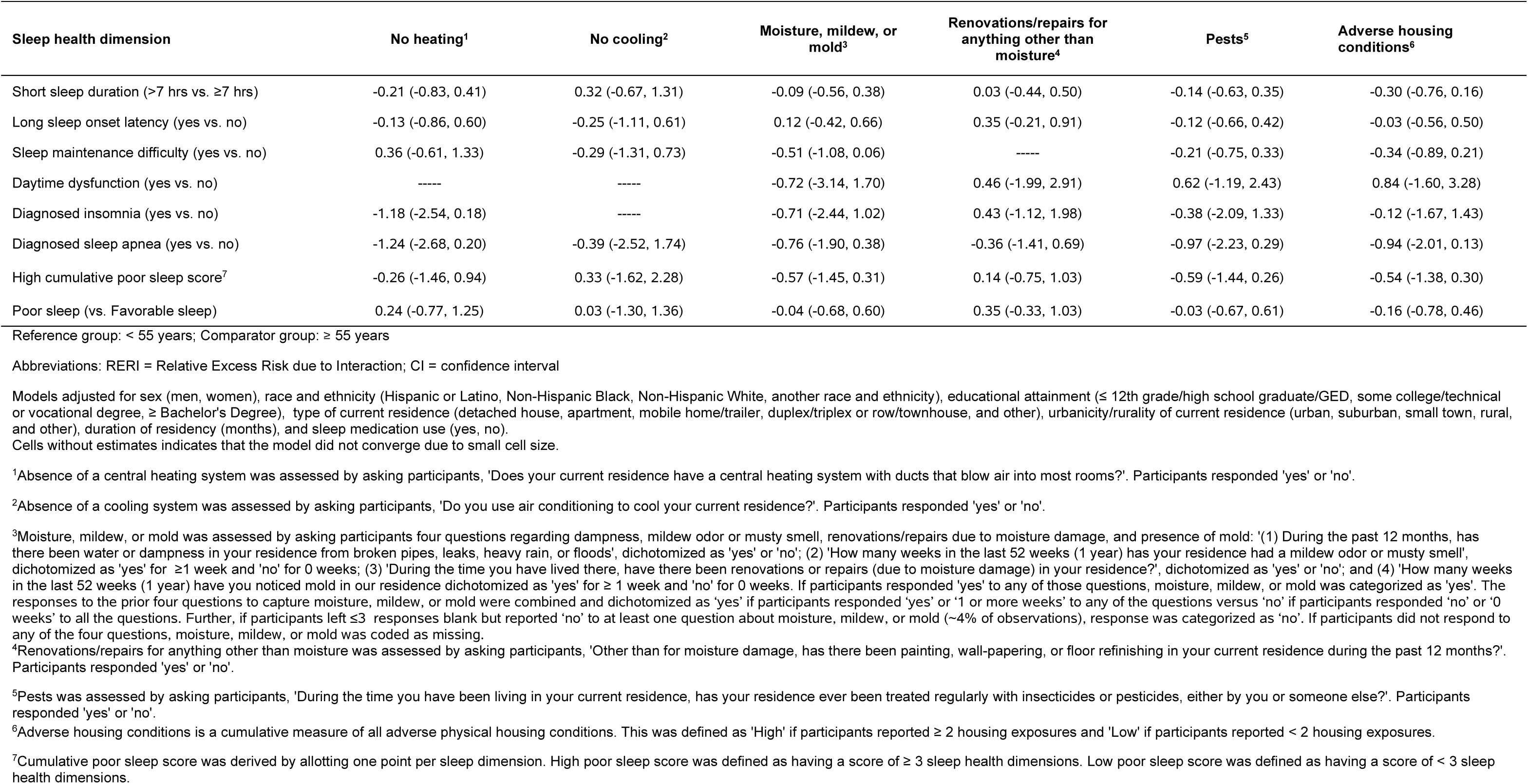
Relative excess risk due to interaction (RERI) and 95% confidence intervals for the joint associations of adverse housing conditions and age with sleep health dimensions.

**Supplemental Table 12.**
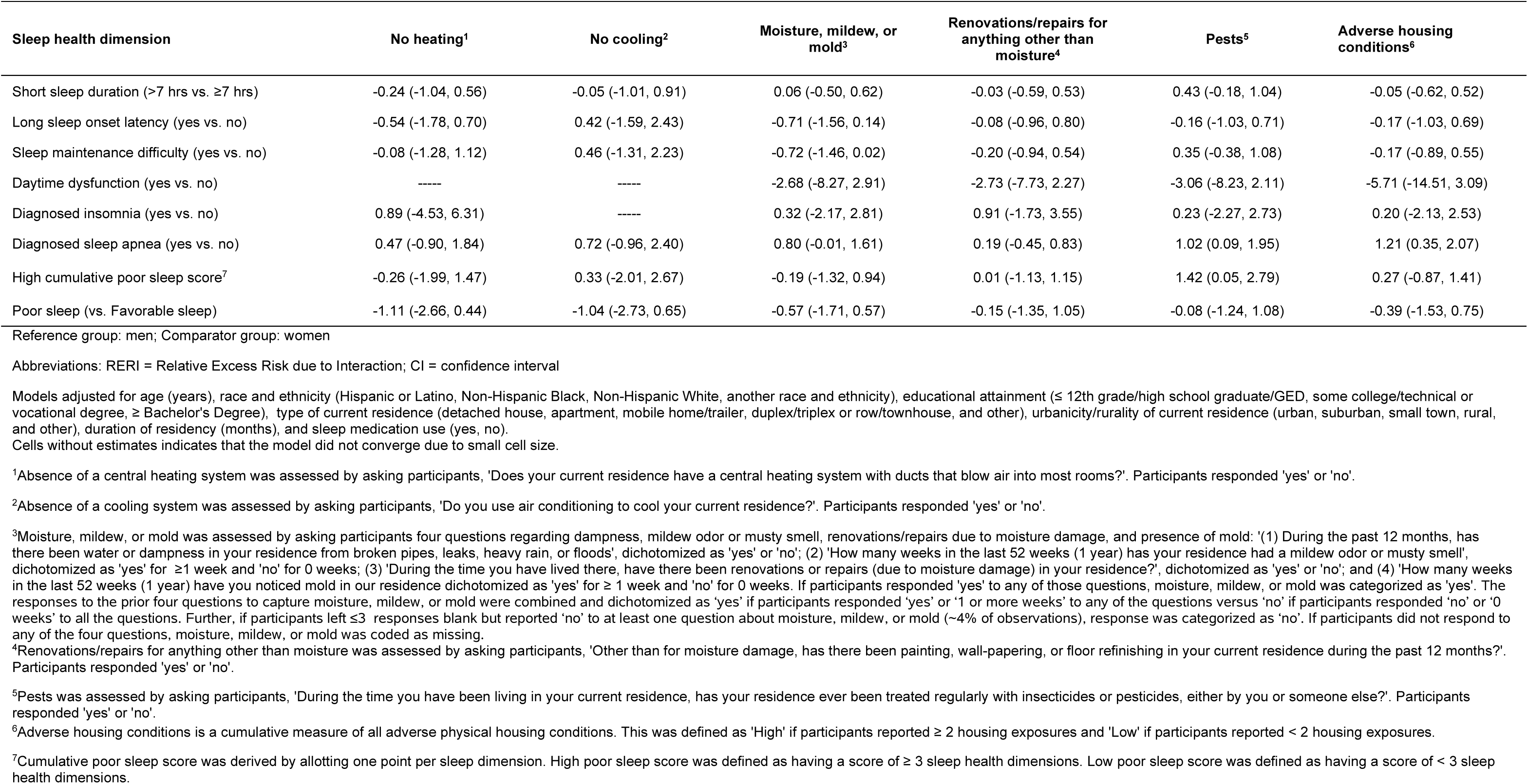
Relative excess risk due to interaction (RERI) and 95% confidence intervals for the joint associations of adverse housing conditions and sex with sleep health dimensions.

**Supplemental Table 13.** Relative excess risk due to interaction (RERI) and 95% confidence intervals for the joint associations of adverse housing conditions and race and ethnicity with sleep health dimensions.

| **Sleep health dimension** | **No heating<sup>1</sup>** | **No cooling<sup>2</sup>** | **Moisture, mildew, or mold<sup>3</sup>** | **Renovations/repairs for anything other than moisture<sup>4</sup>** | **Pests<sup>5</sup>** | **Adverse housing conditions<sup>6</sup>** |
|---|---|---|---|---|---|---|
| **Hispanic or Latino(vs. Non-Hispanic White)** |  |  |  |  |  |  |
| Short sleep duration (>7 hrs vs. ≥7 hrs) | 0.86 (-1.22, 2.94) | 0.75 (-1.77, 3.27) | 0.30 (-1.06, 1.66) | -0.37 (-1.44, 0.70) | -0.87 (-1.93, 0.19) | 0.08 (-1.20, 1.36) |
| Long sleep onset latency (yes vs. no) | 0.02 (-1.66, 1.70) | 1.01 (-2.13, 4.15) | 1.03 (-0.85, 2.91) | -0.30 (-1.46, 0.86) | -1.04 (-2.16, 0.08) | -0.18 (-1.41, 1.05) |
| Sleep maintenance difficulty (yes vs. no) | 0.26 (-1.49, 2.01) | ----- | -0.48 (-1.43, 0.47) | -0.66 (-1.53, 0.21) | -0.06 (-1.23, 1.11) | -0.58 (-1.45, 0.29) |
| Daytime dysfunction (yes vs. no) | ----- | ----- | ----- | ----- | ----- | ----- |
| Diagnosed insomnia (yes vs. no) | ----- | ----- | ----- | 1.08 (-5.42, 7.58) | -0.11 (-5.49, 5.27) | ----- |
| Diagnosed sleep apnea (yes vs. no) | ----- | ----- | 0.36 (-2.24, 2.96) | 1.40 (-1.94, 4.74) | -0.94 (-3.08, 1.20) | 0.61 (-2.03, 3.25) |
| High cumulative poor sleep score<sup>7</sup> | -0.16 (-2.84, 2.52) | ----- | 1.07 (-2.07, 4.21) | -0.59 (-2.37, 1.19) | -1.34 (-3.11, 0.43) | -0.52 (-2.32, 1.28) |
| Poor sleep (vs. Favorable sleep) | -0.73 (-2.56, 1.10) | 0.89 (-3.12, 4.90) | -0.02 (-1.94, 1.90) | -1.14 (-2.57, 0.29) | -1.14 (-2.75, 0.47) | -0.67 (-2.23, 0.89) |
| **Non-Hispanic Black (vs. Non-Hispanic White)** |  |  |  |  |  |  |
| Short sleep duration (>7 hrs vs. ≥7 hrs) | -1.06 (-2.23, 0.11) | -0.38 (-2.31, 1.55) | -0.71 (-2.04, 0.62) | -0.67 (-2.01, 0.67) | -0.62 (-2.09, 0.85) | -0.95 (-2.28, 0.38) |
| Long sleep onset latency (yes vs. no) | -0.11 (-2.21, 1.99) | -0.92 (-2.07, 0.23) | -0.15 (-1.72, 1.42) | -0.39 (-1.87, 1.09) | -0.43 (-1.88, 1.02) | -0.29 (-1.80, 1.22) |
| Sleep maintenance difficulty (yes vs. no) | 0.02 (-1.57, 1.61) | ----- | 0.46 (-1.16, 2.08) | 0.14 (-1.31, 1.59) | 0.27 (-1.03, 1.57) | 0.40 (-1.15, 1.95) |
| Daytime dysfunction (yes vs. no) | ----- | ----- | ----- | ----- | ----- | ----- |
| Diagnosed insomnia (yes vs. no) | ----- | ----- | ----- | -0.05 (-5.29, 5.19) | 0.17 (-5.87, 6.21) | ----- |
| Diagnosed sleep apnea (yes vs. no) | ----- | ----- | 0.71 (-2.27, 3.69) | -0.38 (-2.49, 1.73) | 0.34 (-2.41, 3.09) | 0.37 (-2.25, 2.99) |
| High cumulative poor sleep score<sup>7</sup> | -0.58 (-3.97, 2.81) | ----- | 0.14 (-2.85, 3.13) | -0.24 (-3.09, 2.61) | -0.47 (-3.08, 2.14) | -0.08 (-2.94, 2.78) |
| Poor sleep (vs. Favorable sleep) | -0.87 (-3.04, 1.30) | -1.17 (-2.85, 0.51) | -0.52 (-2.38, 1.34) | -0.67 (-2.52, 1.18) | -0.59 (-2.43, 1.25) | -0.55 (-2.40, 1.30) |

Reference group: Non-Hispanic White
Abbreviations: RERI = Relative Excess Risk due to Interaction; CI = confidence interval
Models adjusted for age (years), sex (men, women), educational attainment (≤ 12th grade/high school graduate/GED, some college/technical or vocational degree, ≥ Bachelor's Degree), type of current residence (detached house, apartment, mobile home/trailer, duplex/triplex or row/townhouse, and other), urbanicity/rurality of current residence (urban, suburban, small town, rural, and other), duration of residency (months), and sleep medication use (yes, no). Cells without estimates indicates that the model did not converge due to small cell size.
<sup>1</sup>Absence of a central heating system was assessed by asking participants, 'Does your current residence have a central heating system with ducts that blow air into most rooms?'. Participants responded 'yes' or 'no'.
<sup>2</sup>Absence of a cooling system was assessed by asking participants, 'Do you use air conditioning to cool your current residence?'. Participants responded 'yes' or 'no'.
<sup>3</sup>Moisture, mildew, or mold was assessed by asking participants four questions regarding dampness, mildew odor or musty smell, renovations/repairs due to moisture damage, and presence of mold: '(1) During the past 12 months, has there been water or dampness in your residence from broken pipes, leaks, heavy rain, or floods', dichotomized as 'yes' or 'no'; (2) 'How many weeks in the last 52 weeks (1 year) has your residence had a mildew odor or musty smell', dichotomized as 'yes' for ≥1 week and 'no' for 0 weeks; (3) 'During the time you have lived there, have there been renovations or repairs (due to moisture damage) in your residence?', dichotomized as 'yes' or 'no'; and (4) 'How many weeks in the last 52 weeks (1 year) have you noticed mold in our residence dichotomized as 'yes' for ≥ 1 week and 'no' for 0 weeks. If participants responded 'yes' to any of those questions, moisture, mildew, or mold was categorized as 'yes'. The responses to the prior four questions to capture moisture, mildew, or mold were combined and dichotomized as ‘yes’ if participants responded ‘yes’ or ‘1 or more weeks’ to any of the questions versus ‘no’ if participants responded ‘no’ or ‘0 weeks’ to all the questions. Further, if participants left ≤3 responses blank but reported ‘no’ to at least one question about moisture, mildew, or mold (~4% of observations), response was categorized as ‘no’. If participants did not respond to any of the four questions, moisture, mildew, or mold was coded as missing.
<sup>4</sup>Renovations/repairs for anything other than moisture was assessed by asking participants, 'Other than for moisture damage, has there been painting, wall-papering, or floor refinishing in your current residence during the past 12 months?'. Participants responded 'yes' or 'no'.
<sup>5</sup>Pests was assessed by asking participants, 'During the time you have been living in your current residence, has your residence ever been treated regularly with insecticides or pesticides, either by you or someone else?'. Participants responded 'yes' or 'no'.
<sup>6</sup>Adverse housing conditions is a cumulative measure of all adverse physical housing conditions. This was defined as 'High' if participants reported ≥ 2 housing exposures and 'Low' if participants reported < 2 housing exposures.
<sup>7</sup>Cumulative poor sleep score was derived by allotting one point per sleep dimension. High poor sleep score was defined as having a score of ≥ 3 sleep health dimensions. Low poor sleep score was defined as having a score of < 3 sleep health dimensions.

**Supplemental Table 14.**
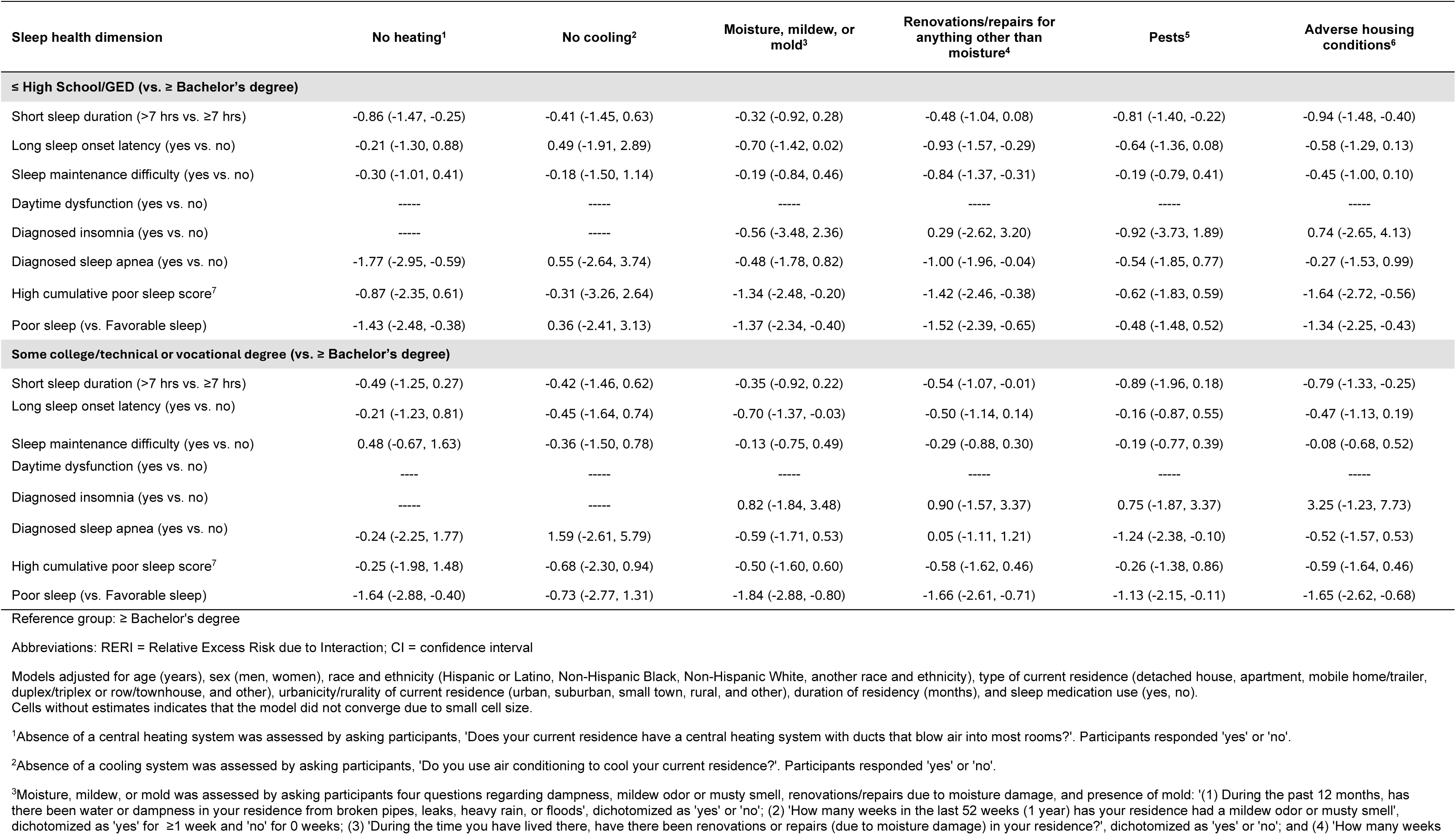
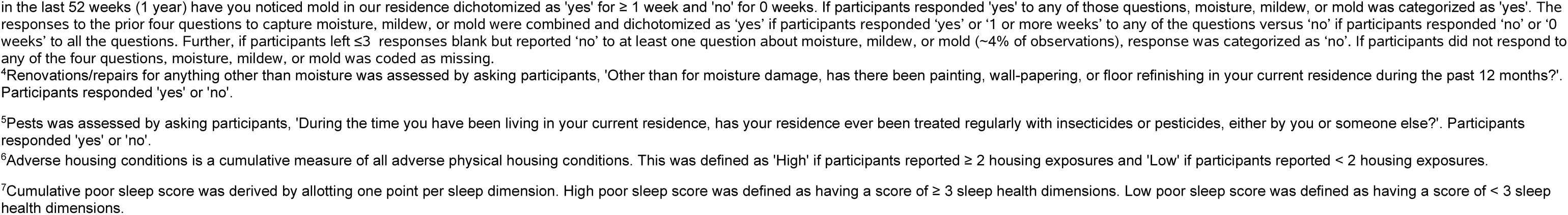
Relative excess risk due to interaction (RERI) and 95% confidence intervals for the joint associations of adverse housing conditions and educational attainment with sleep health dimensions.

| **Sleep health dimension** | **No heating<sup>1</sup>** | **No cooling<sup>2</sup>** | **Moisture, mildew, or mold<sup>3</sup>** | **Renovations/repairs for anything other than moisture<sup>4</sup>** | **Pests<sup>5</sup>** | **Adverse housing conditions<sup>6</sup>** |
|---|---|---|---|---|---|---|
| **≤ High School/GED (vs. ≥ Bachelor’s degree)** |  |  |  |  |  |  |
| Short sleep duration (>7 hrs vs. ≥7 hrs) | -0.86 (-1.47, -0.25) | -0.41 (-1.45, 0.63) | -0.32 (-0.92, 0.28) | -0.48 (-1.04, 0.08) | -0.81 (-1.40, -0.22) | -0.94 (-1.48, -0.40) |
| Long sleep onset latency (yes vs. no) | -0.21 (-1.30, 0.88) | 0.49 (-1.91, 2.89) | -0.70 (-1.42, 0.02) | -0.93 (-1.57, -0.29) | -0.64 (-1.36, 0.08) | -0.58 (-1.29, 0.13) |
| Sleep maintenance difficulty (yes vs. no) | -0.30 (-1.01, 0.41) | -0.18 (-1.50, 1.14) | -0.19 (-0.84, 0.46) | -0.84 (-1.37, -0.31) | -0.19 (-0.79, 0.41) | -0.45 (-1.00, 0.10) |
| Daytime dysfunction (yes vs. no) | ----- | ----- | ----- | ----- | ----- | ----- |
| Diagnosed insomnia (yes vs. no) | ----- | ----- | -0.56 (-3.48, 2.36) | 0.29 (-2.62, 3.20) | -0.92 (-3.73, 1.89) | 0.74 (-2.65, 4.13) |
| Diagnosed sleep apnea (yes vs. no) | -1.77 (-2.95, -0.59) | 0.55 (-2.64, 3.74) | -0.48 (-1.78, 0.82) | -1.00 (-1.96, -0.04) | -0.54 (-1.85, 0.77) | -0.27 (-1.53, 0.99) |
| High cumulative poor sleep score<sup>7</sup> | -0.87 (-2.35, 0.61) | -0.31 (-3.26, 2.64) | -1.34 (-2.48, -0.20) | -1.42 (-2.46, -0.38) | -0.62 (-1.83, 0.59) | -1.64 (-2.72, -0.56) |
| Poor sleep (vs. Favorable sleep) | -1.43 (-2.48, -0.38) | 0.36 (-2.41, 3.13) | -1.37 (-2.34, -0.40) | -1.52 (-2.39, -0.65) | -0.48 (-1.48, 0.52) | -1.34 (-2.25, -0.43) |
| **Some college/technical or vocational degree (vs. ≥ Bachelor’s degree)** |  |  |  |  |  |  |
| Short sleep duration (>7 hrs vs. ≥7 hrs) | -0.49 (-1.25, 0.27) | -0.42 (-1.46, 0.62) | -0.35 (-0.92, 0.22) | -0.54 (-1.07, -0.01) | -0.89 (-1.96, 0.18) | -0.79 (-1.33, -0.25) |
| Long sleep onset latency (yes vs. no) | -0.21 (-1.23, 0.81) | -0.45 (-1.64, 0.74) | -0.70 (-1.37, -0.03) | -0.50 (-1.14, 0.14) | -0.16 (-0.87, 0.55) | -0.47 (-1.13, 0.19) |
| Sleep maintenance difficulty (yes vs. no) | 0.48 (-0.67, 1.63) | -0.36 (-1.50, 0.78) | -0.13 (-0.75, 0.49) | -0.29 (-0.88, 0.30) | -0.19 (-0.77, 0.39) | -0.08 (-0.68, 0.52) |
| Daytime dysfunction (yes vs. no) | ---- | ----- | ----- | ----- | ----- | ----- |
| Diagnosed insomnia (yes vs. no) | ----- | ----- | 0.82 (-1.84, 3.48) | 0.90 (-1.57, 3.37) | 0.75 (-1.87, 3.37) | 3.25 (-1.23, 7.73) |
| Diagnosed sleep apnea (yes vs. no) | -0.24 (-2.25, 1.77) | 1.59 (-2.61, 5.79) | -0.59 (-1.71, 0.53) | 0.05 (-1.11, 1.21) | -1.24 (-2.38, -0.10) | -0.52 (-1.57, 0.53) |
| High cumulative poor sleep score<sup>7</sup> | -0.25 (-1.98, 1.48) | -0.68 (-2.30, 0.94) | -0.50 (-1.60, 0.60) | -0.58 (-1.62, 0.46) | -0.26 (-1.38, 0.86) | -0.59 (-1.64, 0.46) |
| Poor sleep (vs. Favorable sleep) | -1.64 (-2.88, -0.40) | -0.73 (-2.77, 1.31) | -1.84 (-2.88, -0.80) | -1.66 (-2.61, -0.71) | -1.13 (-2.15, -0.11) | -1.65 (-2.62, -0.68) |

Reference group: ≥ Bachelor's degree
Abbreviations: RERI = Relative Excess Risk due to Interaction; CI = confidence interval
Models adjusted for age (years), sex (men, women), race and ethnicity (Hispanic or Latino, Non-Hispanic Black, Non-Hispanic White, another race and ethnicity), type of current residence (detached house, apartment, mobile home/trailer, duplex/triplex or row/townhouse, and other), urbanicity/rurality of current residence (urban, suburban, small town, rural, and other), duration of residency (months), and sleep medication use (yes, no).
Cells without estimates indicates that the model did not converge due to small cell size.
<sup>1</sup>Absence of a central heating system was assessed by asking participants, 'Does your current residence have a central heating system with ducts that blow air into most rooms?'. Participants responded 'yes' or 'no'.
<sup>2</sup>Absence of a cooling system was assessed by asking participants, 'Do you use air conditioning to cool your current residence?'. Participants responded 'yes' or 'no'.
<sup>3</sup>Moisture, mildew, or mold was assessed by asking participants four questions regarding dampness, mildew odor or musty smell, renovations/repairs due to moisture damage, and presence of mold: '(1) During the past 12 months, has there been water or dampness in your residence from broken pipes, leaks, heavy rain, or floods', dichotomized as 'yes' or 'no'; (2) 'How many weeks in the last 52 weeks (1 year) has your residence had a mildew odor or musty smell', dichotomized as 'yes' for ≥1 week and 'no' for 0 weeks; (3) 'During the time you have lived there, have there been renovations or repairs (due to moisture damage) in your residence?', dichotomized as 'yes' or 'no'; and (4) 'How many weeks in the last 52 weeks (1 year) have you noticed mold in our residence dichotomized as 'yes' for ≥ 1 week and 'no' for 0 weeks. If participants responded 'yes' to any of those questions, moisture, mildew, or mold was categorized as 'yes'. The responses to the prior four questions to capture moisture, mildew, or mold were combined and dichotomized as ‘yes’ if participants responded ‘yes’ or ‘1 or more weeks’ to any of the questions versus ‘no’ if participants responded ‘no’ or ‘0 weeks’ to all the questions. Further, if participants left ≤3 responses blank but reported ‘no’ to at least one question about moisture, mildew, or mold (~4% of observations), response was categorized as ‘no’. If participants did not respond to any of the four questions, moisture, mildew, or mold was coded as missing.
<sup>4</sup>Renovations/repairs for anything other than moisture was assessed by asking participants, 'Other than for moisture damage, has there been painting, wall-papering, or floor refinishing in your current residence during the past 12 months?'. Participants responded 'yes' or 'no'.
<sup>5</sup>Pests was assessed by asking participants, 'During the time you have been living in your current residence, has your residence ever been treated regularly with insecticides or pesticides, either by you or someone else?'. Participants responded 'yes' or 'no'.
<sup>6</sup>Adverse housing conditions is a cumulative measure of all adverse physical housing conditions. This was defined as 'High' if participants reported ≥ 2 housing exposures and 'Low' if participants reported < 2 housing exposures.
<sup>7</sup>Cumulative poor sleep score was derived by allotting one point per sleep dimension. High poor sleep score was defined as having a score of ≥ 3 sleep health dimensions. Low poor sleep score was defined as having a score of < 3 sleep health dimensions.

**Supplemental Table 15.** Relative excess risk due to interaction (RERI) and 95% confidence intervals for the joint associations of adverse housing conditions and type of current residence with sleep health dimensions.

| **Sleep health dimension** | **No heating<sup>1</sup>** | **No cooling<sup>2</sup>** | **Moisture, mildew, or mold<sup>3</sup>** | **Renovations/repairs for anything other than moisture<sup>4</sup>** | **Pests<sup>5</sup>** | **Adverse housing conditions<sup>6</sup>** |
|---|---|---|---|---|---|---|
| **Apartments (vs. Detached house)** |  |  |  |  |  |  |
| Short sleep duration (>7 hrs vs. ≥7 hrs) | 1.00 (-1.73, 3.73) | 0.45 (-2.40, 3.30) | 0.09 (-1.06, 1.24) | -0.03 (-1.09, 1.03) | ----- | 0.37 (-0.88, 1.62) |
| Long sleep onset latency (yes vs. no) | -0.25 (-1.83, 1.33) | -0.00 (-1.75, 1.75) | -0.37 (-1.76, 1.02) | -0.17 (-1.59, 1.25) | -0.16 (-1.82, 1.50) | -0.41 (-1.76, 0.94) |
| Sleep maintenance difficulty (yes vs. no) | -0.30 (-2.05, 1.45) | ----- | 0.03 (-1.40, 1.46) | -0.26 (-1.71, 1.19) | 0.47 (-1.20, 2.14) | -0.08 (-1.47, 1.31) |
| Daytime dysfunction (yes vs. no) | ----- | ----- | ----- | 0.90 (-5.60, 7.40) | ----- | 1.91 (-6.22, 10.04) |
| Diagnosed insomnia (yes vs. no) | ----- | ----- | ----- | ----- | 2.70 (-7.38, 12.78) | ----- |
| Diagnosed sleep apnea (yes vs. no) | -0.08 (-1.95, 1.79) | ----- | -0.10 (-1.17, 0.97) | 0.53 (-0.87, 1.93) | 0.36 (-1.24, 1.96) | 0.65 (-0.83, 2.13) |
| High cumulative poor sleep score<sup>7</sup> | -0.32 (-3.18, 2.54) | ----- | 0.36 (-2.24, 2.96) | ----- | -0.21 (-2.81, 2.39) | -0.27 (-3.00, 2.46) |
| Poor sleep (vs. Favorable sleep) | -0.01 (-2.54, 2.52) | ----- | -0.24 (-1.90, 1.42) | -0.66 (-2.18, 0.86) | -0.48 (-2.34, 1.38) | -0.37 (-1.95, 1.21) |
| **Duplex/Triplex or Row/Town house (vs. Detached house)** |  |  |  |  |  |  |
| Short sleep duration (>7 hrs vs. ≥7 hrs) | 0.04 (-1.79, 1.87) | 0.03 (-2.50, 2.56) | -0.03 (-1.31, 1.25) | -0.15 (-1.34, 1.04) | -0.38 (-1.80, 1.04) | 0.02 (-1.27, 1.31) |
| Long sleep onset latency (yes vs. no) | -0.15 (-1.84, 1.54) | 0.28 (-1.79, 2.35) | -0.11 (-1.59, 1.37) | -0.35 (-1.66, 0.96) | -0.05 (-1.78, 1.68) | -0.04 (-1.55, 1.47) |
| Sleep maintenance difficulty (yes vs. no) | -0.10 (-2.18, 1.98) | ----- | 0.17 (-1.35, 1.69) | -0.18 (-1.69, 1.33) | 0.18 (-1.31, 1.67) | 0.15 (-1.39, 1.69) |
| Daytime dysfunction (yes vs. no) | ----- | ----- | ----- | -0.59 (-3.87, 2.69) | ----- | -0.44 (-4.14, 3.26) |
| Diagnosed insomnia (yes vs. no) | ----- | ----- | ----- | ----- | 0.44 (-5.45, 6.33) | ----- |
| Diagnosed sleep apnea (yes vs. no) | -0.02 (-2.95, 2.91) | ----- | 0.02 (-1.68, 1.72) | -0.00 (-1.52, 1.52) | -0.95 (-2.46, 0.56) | -0.04 (-1.57, 1.49) |
| High cumulative poor sleep score<sup>7</sup> | -0.75 (-2.78, 1.28) | ----- | 0.25 (-2.24, 2.74) | ----- | 0.10 (-2.47, 2.67) | 0.39 (-3.16, 3.94) |
| Poor sleep (vs. Favorable sleep) | -0.11 (-2.28, 2.06) | ----- | 0.00 (-1.63, 1.63) | -0.30 (-1.85, 1.25) | 0.05 (-1.86, 1.96) | 0.30 (-1.47, 2.07) |
| **Mobile home/Trailer (vs. Detached house)** |  |  |  |  |  |  |
| Short sleep duration (>7 hrs vs. ≥7 hrs) | 0.52 (-1.91, 2.95) | -0.33 (-2.15, 1.49) | 0.25 (-1.11, 1.61) | -0.16 (-1.35, 1.03) | -1.23 (-2.47, 0.01) | -0.25 (-1.44, 0.94) |
| Long sleep onset latency (yes vs. no) | 1.07 (-1.97, 4.11) | 0.54 (-1.82, 2.90) | -0.33 (-1.70, 1.04) | -0.07 (-1.52, 1.38) | -0.24 (-1.82, 1.34) | -0.41 (-1.76, 0.94) |
| Sleep maintenance difficulty (yes vs. no) | 0.97 (-3.02, 4.96) | ----- | -0.05 (-1.44, 1.34) | -0.19 (-1.71, 1.33) | -0.44 (-1.65, 0.77) | -0.08 (-1.47, 1.31) |
| Daytime dysfunction (yes vs. no) | ----- | ----- | ----- | -2.99 (-10.17, 4.19) | ----- | 1.91 (-6.22, 10.04) |
| Diagnosed insomnia (yes vs. no) | ----- | ----- | ----- | ----- | -0.76 (-5.64, 4.12) | ----- |
| Diagnosed sleep apnea (yes vs. no) | -0.62 (-3.25, 2.01) | ----- | 0.46 (-1.84, 2.76) | -0.06 (-2.02, 1.90) | -0.81 (-2.72, 1.10) | 0.65 (-0.83, 2.13) |
| High cumulative poor sleep score<sup>7</sup> | 1.24 (-4.80, 7.28) | ----- | 0.64 (-2.26, 3.54) | ----- | -0.79 (-3.15, 1.57) | -0.27 (-3.00, 2.46) |
| Poor sleep (vs. Favorable sleep) | -0.42 (-2.26, 1.42) | ----- | -0.79 (-2.26, 0.68) | -0.75 (-2.11, 0.61) | -0.69 (-2.38, 1.00) | -0.37 (-1.95, 1.21) |

Reference group: Detached house
Abbreviations: RERI = Relative Excess Risk due to Interaction; CI = confidence interval
Models adjusted for age (years), sex (men, women), race and ethnicity (Hispanic or Latino, Non-Hispanic Black, Non-Hispanic White, another race and ethnicity), educational attainment (≤ 12th grade/high school graduate/GED, some college/technical or vocational degree, ≥ Bachelor's Degree), urbanicity/rurality of current residence (urban, suburban, small town, rural, and other), duration of residency (months), and sleep medication use (yes, no).
Cells without estimates indicates that the model did not converge due to small cell size.
<sup>1</sup>Absence of a central heating system was assessed by asking participants, 'Does your current residence have a central heating system with ducts that blow air into most rooms?'. Participants responded 'yes' or 'no'.
<sup>2</sup>Absence of a cooling system was assessed by asking participants, 'Do you use air conditioning to cool your current residence?'. Participants responded 'yes' or 'no'.
<sup>3</sup>Moisture, mildew, or mold was assessed by asking participants four questions regarding dampness, mildew odor or musty smell, renovations/repairs due to moisture damage, and presence of mold: '(1) During the past 12 months, has there been water or dampness in your residence from broken pipes, leaks, heavy rain, or floods', dichotomized as 'yes' or 'no'; (2) 'How many weeks in the last 52 weeks (1 year) has your residence had a mildew odor or musty smell', dichotomized as 'yes' for ≥1 week and 'no' for 0 weeks; (3) 'During the time you have lived there, have there been renovations or repairs (due to moisture damage) in your residence?', dichotomized as 'yes' or 'no'; and (4) 'How many weeks in the last 52 weeks (1 year) have you noticed mold in our residence dichotomized as 'yes' for ≥ 1 week and 'no' for 0 weeks. If participants responded 'yes' to any of those questions, moisture, mildew, or mold was categorized as 'yes'. The responses to the prior four questions to capture moisture, mildew, or mold were combined and dichotomized as ‘yes’ if participants responded ‘yes’ or ‘1 or more weeks’ to any of the questions versus ‘no’ if participants responded ‘no’ or ‘0 weeks’ to all the questions. Further, if participants left ≤3 responses blank but reported ‘no’ to at least one question about moisture, mildew, or mold (~4% of observations), response was categorized as ‘no’. If participants did not respond to any of the four questions, moisture, mildew, or mold was coded as missing.
<sup>4</sup>Renovations/repairs for anything other than moisture was assessed by asking participants, 'Other than for moisture damage, has there been painting, wall-papering, or floor refinishing in your current residence during the past 12 months?'. Participants responded 'yes' or 'no'.
<sup>5</sup>Pests was assessed by asking participants, 'During the time you have been living in your current residence, has your residence ever been treated regularly with insecticides or pesticides, either by you or someone else?'. Participants responded 'yes' or 'no'.
<sup>6</sup>Adverse housing conditions is a cumulative measure of all adverse physical housing conditions. This was defined as 'High' if participants reported ≥ 2 housing exposures and 'Low' if participants reported < 2 housing exposures.
<sup>7</sup>Cumulative poor sleep score was derived by allotting one point per sleep dimension. High poor sleep score was defined as having a score of ≥ 3 sleep health dimensions. Low poor sleep score was defined as having a score of < 3 sleep health dimensions.

**Supplemental Table 16.**
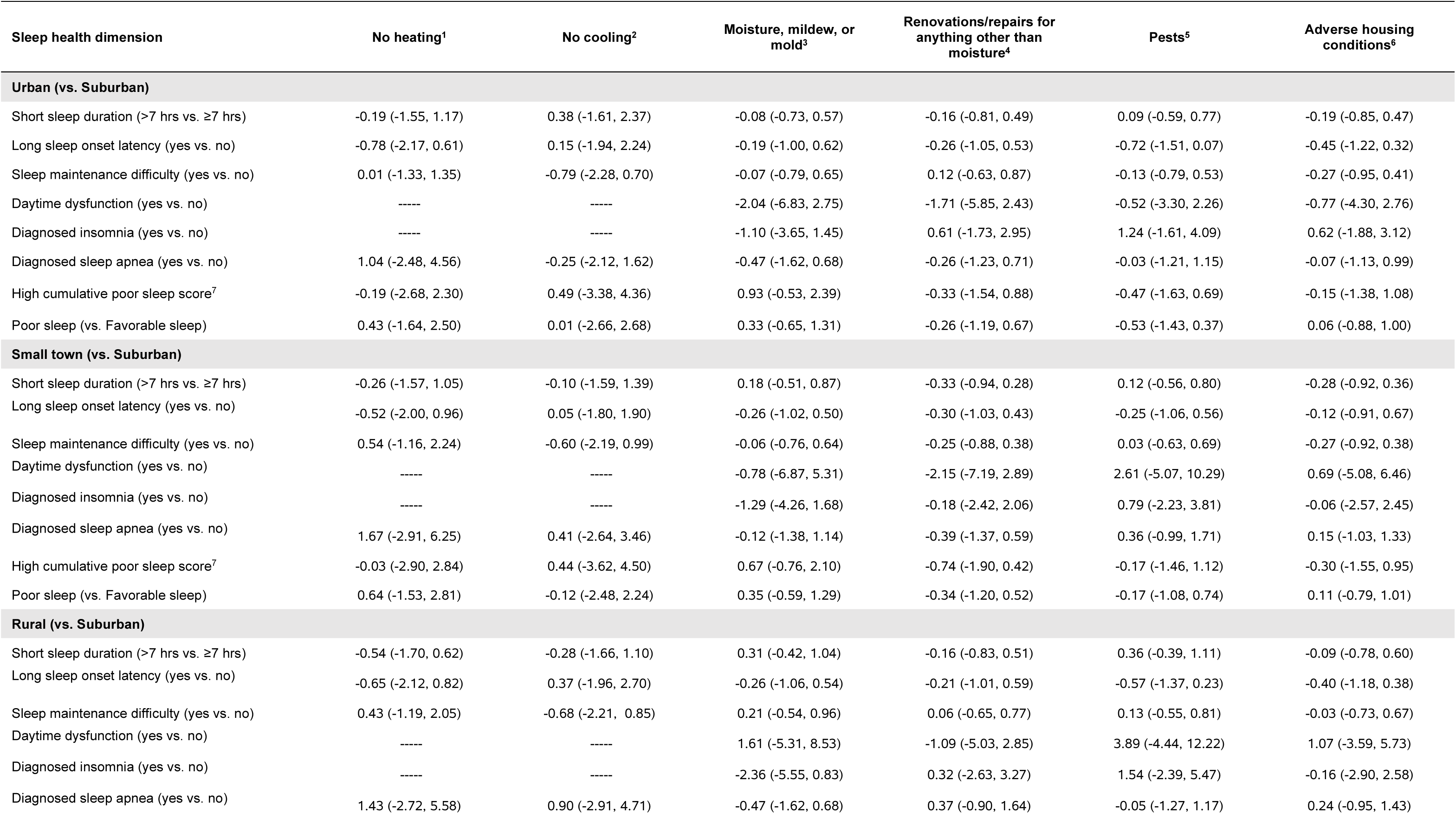
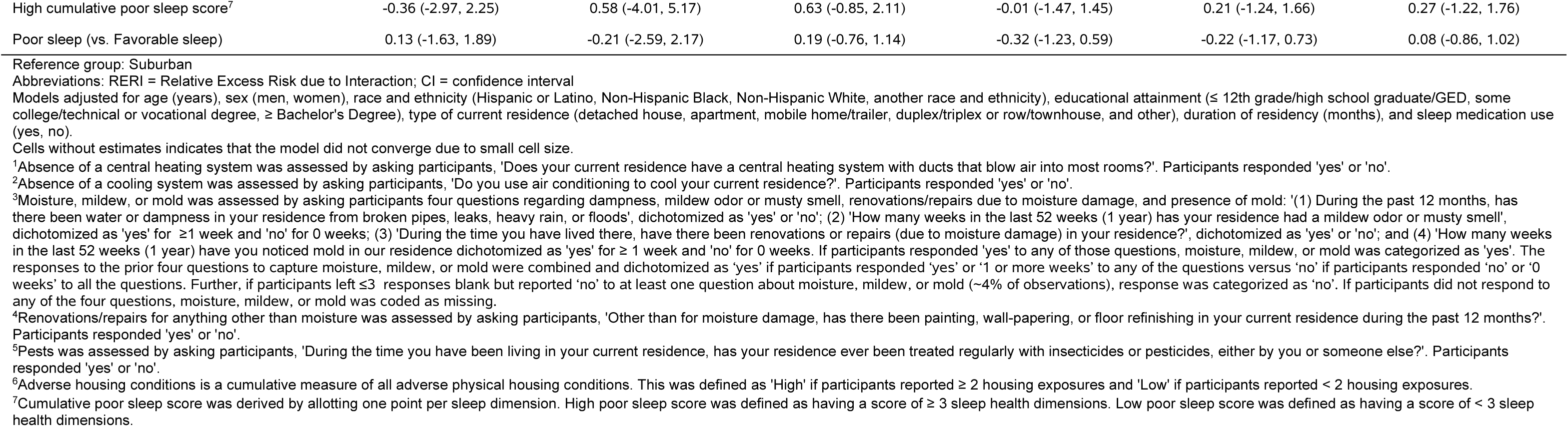
Relative excess risk due to interaction (RERI) and 95% confidence intervals for the joint associations of adverse housing conditions and urbanicity/rurality with sleep health dimensions.

**Supplemental Table 17.**
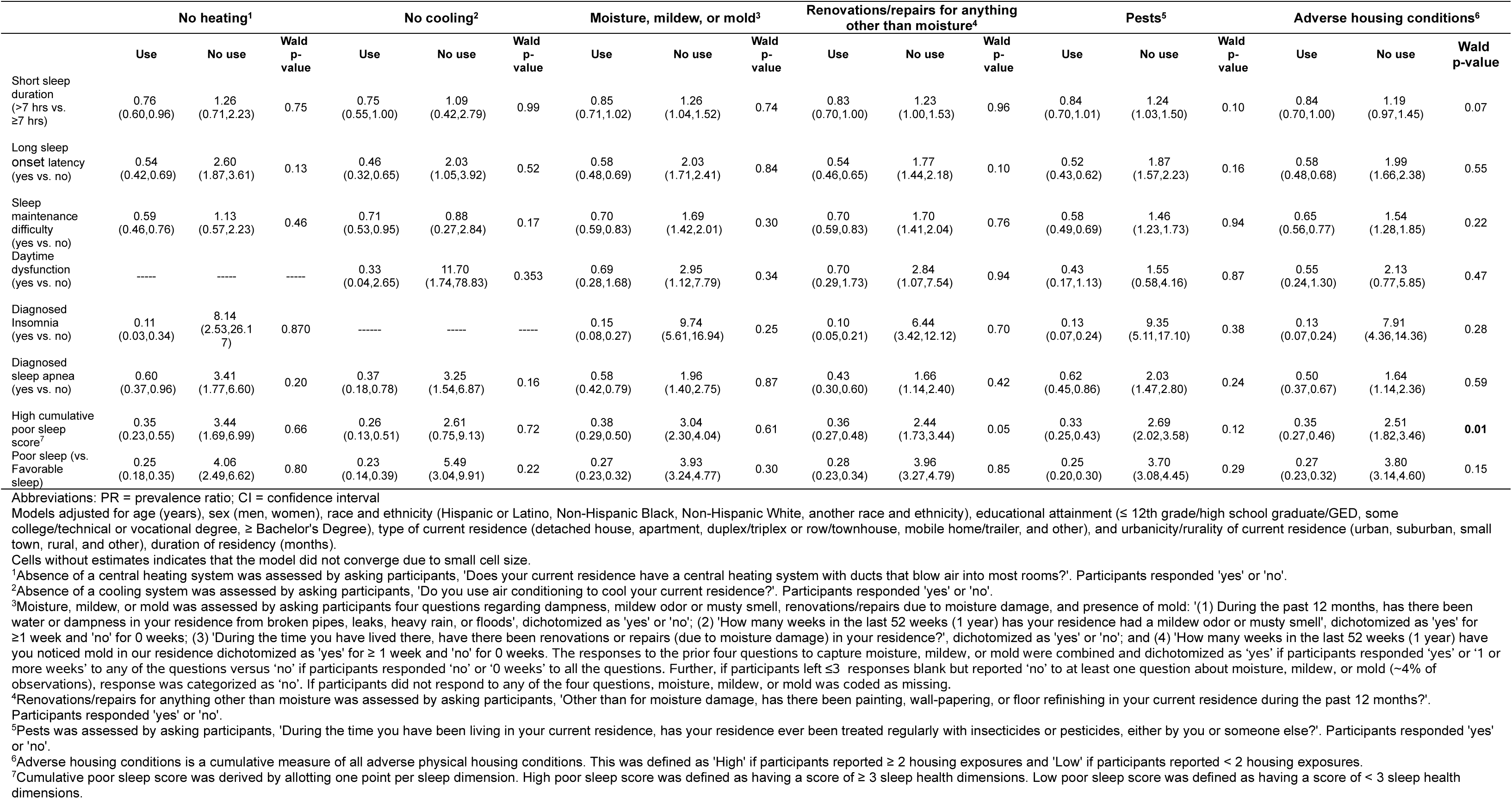
Prevalence ratios and 95% confidence intervals for adverse housing conditions and sleep health dimensions, stratified by sleep medication use.

**Supplemental Table 18.**
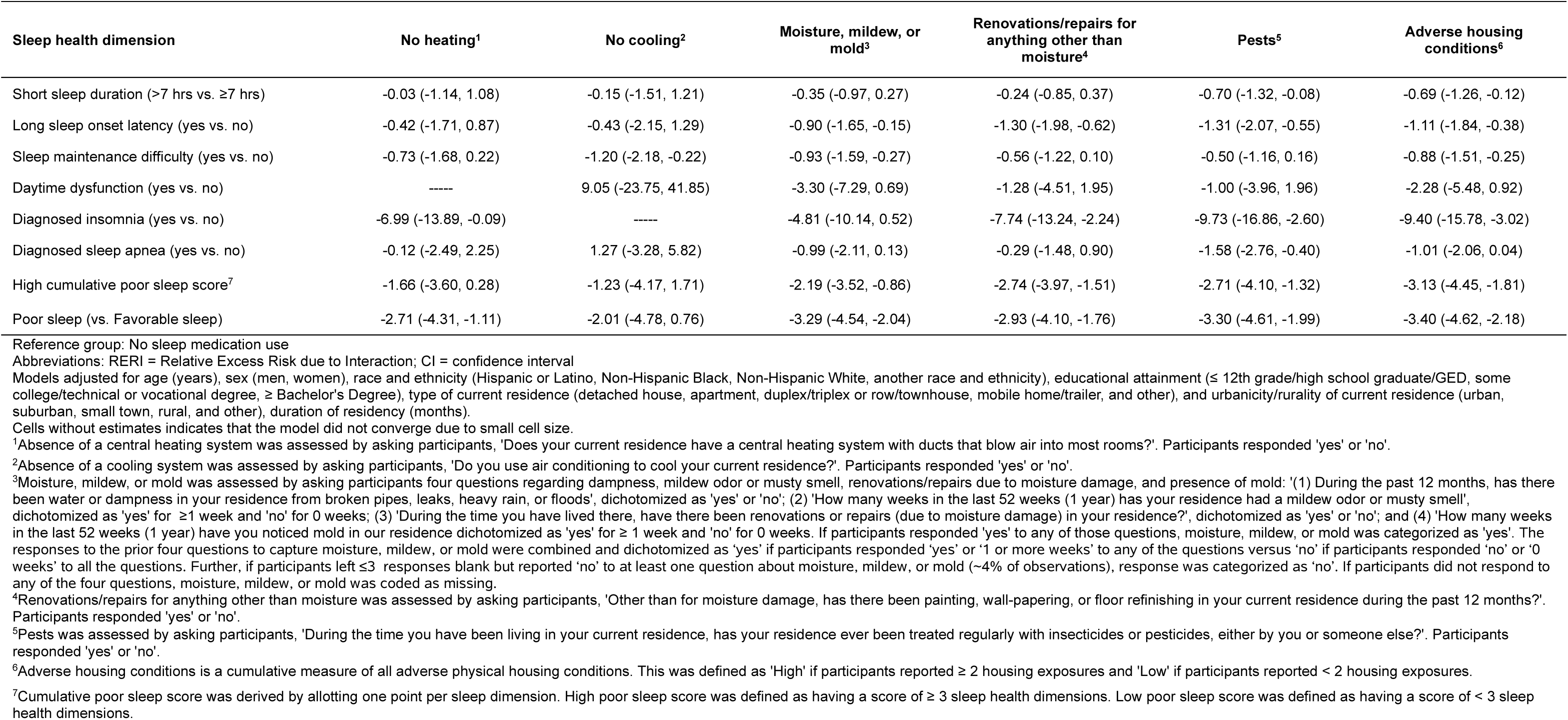
Relative excess risk due to interaction (RERI) and 95% confidence intervals for the joint associations of adverse housing conditions and sleep medication use with sleep health dimensions.

## Notes

### Competing Interest Statement

The authors have declared no competing interest.

### Author Declarations

The National Institutes of Health Institutional Review board approved the study protocol (NIH IRB #04E0053), and participants provided written informed consent.

